# Rapid LAMP Assay Development for Diverse Viral Threats using Machine Learning-Guided Primer Design

**DOI:** 10.64898/2026.12.07.26369868

**Authors:** Zoë C. Levine, Tsion Abay, Sameed M. Siddiqui, Krithik Ramesh, Nisha Gopal, Ian Baudi, Oludayo Oluwaseyi Ope-ewe, Ibrahim Umaru Fofanah, Ogundana Kehinde Ebenezer, Mudasiru Saibu, Maariam Manjia Rogers, Agnes Njeandoh Folefac, Ayotunde Sijuwola, Josiah S. George, Albert Boakai, Carmilia Johnson, Sampson Goah, Francis Omega Somah, Michael Gomez, Kyle McMahon, S. Chan Baek, John Demby Sandi, Tiangay PMS Kallon, Mohamed S. Kamara, Harouna Soumare, Kemah Vivian Lymas Tegli, Taylor Brock-Fisher, Yuanyuan Wang, Bryce Asay, Ketan Patel, Matthew R. Mauldin, J. Hellen Amuguni, Jonathon D. Gass, Dolo Nosamiefan, Philomena Eromon, Hannah Knoll, Eugenia Rojas-Puente, Colby Wilkason, Chelsea I’Anson, Natalia Wewior, Marietou M. Paye, Daniel J. Park, Brendan Blumenstiel, Al Ozonoff, Donald S. Grant, Christian T. Happi, Pardis C. Sabeti

## Abstract

Diagnostics for effective outbreak response must be rapidly designed and deployed at the point-of-need while accommodating pathogen sequence diversity. Loop-mediated isothermal amplification (LAMP) offers rapid, low-equipment nucleic acid detection, but its complex primer architecture makes assay design challenging. Here, we optimized a high-throughput platform to accelerate LAMP assay development and generate large-scale experimental datasets for understanding and predicting LAMP primer performance. During the 2025 Mpox outbreak in Sierra Leone, we rapidly designed primers and incorporated them into an extraction-free, portable LAMP assay that achieved 97.8% and 87.5% concordance with the gold-standard qPCR on extracted DNA and direct clinical lesion swabs respectively. For Lassa virus, a highly diverse diagnostic challenge, iterative empirical screening and sequence-guided optimization achieved 53% overall concordance and up to 92.9% concordance to gold-standard RT-qPCR on samples with high viral loads (Ct <30). To identify general determinants of LAMP performance, we designed and tested a synthetic library of over 100,000 LAMP reactions, and found that target abundance, primer identity, and mismatch position strongly influence amplification. We leveraged these data to train a machine-learning (ML) model to predict rapid amplification (Tp <30 min) with ROC-AUC of 0.875 (95% CI, 0.866-0.883) and rank primer sets by amplification speed (Spearman ρ = 0.739, 95% CI, 0.724-0.754). Together, these advances establish the GLAMP (Guided LAMP) primer design platform, an empirically informed framework for scalable diversity-aware LAMP assay design across any pathogen.

## Introduction

Outbreak response depends on diagnostics that can be rapidly adapted to new pathogens and deployed to transmission hotspots. Delays in detection allow outbreaks to spread before public health measures can take effect. Nucleic acid amplification tests (NAATs) such as PCR can be designed rapidly from sequence information and offer high sensitivity and specificity, making them cornerstones of pathogen detection.^1^ Yet their reliance on specialized equipment and trained personnel limits accessibility in many settings. Antigen- and antibody-based rapid tests are easier to distribute but depend on slower, bespoke reagent development. This can delay availability and limit adaptability to evolving threats.^2,3^ Outbreak response therefore needs diagnostic technologies that combine the programmability and precision of molecular assays with the simplicity and reach of rapid tests.

Isothermal amplification offers a path toward more deployable molecular diagnostics by enabling nucleic acid detection without thermocycling which simplifies equipment needs and sample processing workflows.^4,5^ Among these methods, loop-mediated isothermal amplification (LAMP) is particularly promising because of its speed, affordability, and robustness to inhibitors in complex clinical or environmental matrices.^6,7^ During the COVID-19 pandemic, several LAMP-based assays for SARS-CoV-2 received Emergency Use Authorization (EUA) from the U.S. Food and Drug Administration (FDA), demonstrating the potential of LAMP for rapid outbreak response^8^.

A central barrier to broader LAMP deployment is its unusually complex assay design. LAMP requires 4-6 primers with strict positional requirements, creating a large and highly constrained design space. Widely used design tools^9–13^ rely largely on conventional thermodynamic heuristics and often generate many candidate primer sets that require extensive empirical screening. These limitations become particularly consequential for genetically diverse pathogens, where even small numbers of sequence mismatches can alter amplification kinetics and sensitivity.^14,15^ More fundamentally, the field still lacks generalizable empirical rules for predicting which LAMP primer sets will amplify rapidly and robustly across diverse target sequences.^16,17^

Some groups have applied machine learning (ML) to predict LAMP performance but remain constrained by limited training data. Existing models have generally been trained on primer sets generated by conventional design tools, embedding the same underlying biases in features such as GC content, melting temperature, and end stability^18–20^. These datasets also sparsely sample the broader LAMP design space and have not systematically captured viral sequence diversity or the combinatorial effects of multiple point mutations.

To move LAMP assay development toward systematic and scalable prediction, we used a high-throughput empirical platform that densely samples primer design space and directly measures amplification across diverse target sequences, enzyme formulations, and sequence mismatches (Fig. 1a-b). We applied this framework to complementary real-world challenges that test both speed and robustness (Fig. 1c). Mpox virus (MPXV) provided a test of rapid assay development during an active outbreak: during the 2025 Sierra Leone outbreak, we progressed from outbreak sequence data through primer screening, lyophilization, extraction-free sample processing, portable-device integration, and clinical validation.^21–23^ Lassa virus (LASV), a highly diverse endemic virus in West Africa, provided a more stringent test of whether sequence-aware design could improve assay inclusivity across divergent viral lineages and clinical samples.^24^

**Figure 1.**
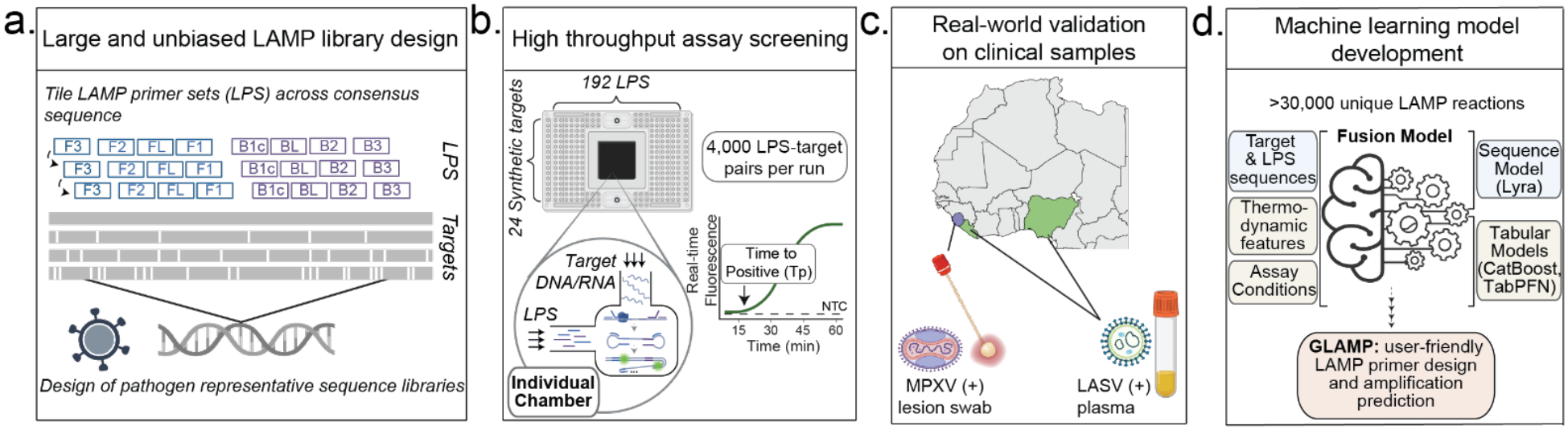
High-throughput LAMP primer screening, clinical validation and ML-based prediction of performance. **(a)** Target sequence libraries were constructed from individual and pan-viral genomes and included a wildtype target and mutant targets capturing the breadth of viral sequence diversity. LAMP primer sets (LPSs) were designed by densely tiling the consensus sequence. **(b)** LPSs were combinatorially screened against wildtype and mutant synthetic targets using the BioMarkX platform. Amplification was monitored in real time via fluorescence, and the time-to-positive (Tp) metric was used to measure performance of each LPS–target pair **(c)** Clinical validation of optimized assays using Mpox-positive lesion swabs and Lassa virus (LASV)-positive plasma collected in West Africa. **(d)** Development of guided LAMP (GLAMP) design tool for prediction of LAMP primer performance. Figure created in part with BioRender.com.

Our broader goal was to move LAMP assay development from pathogen-specific optimization toward a predictive framework that could generalize across pathogens. We therefore paired our empirical platform with artificial intelligence (AI) to predict assay performance across diverse sequences. We generated a large pathogen-agnostic dataset of over 100,000 LAMP reactions using synthetic targets designed to systematically explore sequence and mutation space. These data allowed us to identify general principles governing amplification and to train a ML model that predicts LAMP primer performance directly from primer and target sequence (Fig. 1d). The resulting tool, GLAMP, automates the selection of rapid, reliable LAMP primer sets for existing, new, and evolving pathogens. Together, the work establishes an end-to-end platform for real-time development and deployment of diversity-aware LAMP diagnostics for outbreak response.

## Results

### High-throughput empirical screening enables broad sampling of LAMP primer performance

We utilized a high-throughput, miniaturized LAMP platform to directly measure primer set performance across diverse synthetic nucleic acid targets derived from real-world pathogen sequences.^25^ Using the BioMarkX9 platform, we performed 4,608 simultaneous reactions at 9 nL per reaction, approximately 0.0003× the reagent volume of a conventional 25 μL reaction, substantially reducing reagent use and enabling assay optimization at scale.

We implemented the platform by designing candidate LAMP primer sets across pathogen target regions and testing performance across multiple enzyme formulations and target concentrations. For each pathogen, we selected a conserved 200–345 bp genomic region and densely tiled LAMP primer sets (LPSs) across its consensus sequence (Figure 1a). Each LPS contained outer primers (F3, B3), inner primers (FIP [F1c + F2], BIP [B1c + B2]) and loop primers (FL, BL). We evaluated two widely used Bst isoforms—SuperScript IV-RT LAMP (Bst-SS, ThermoFisher) and WarmStart Bst 2.0 (Bst-2.0-WS, New England Biolabs), alongside the newer WarmStart Bst-XT (Bst-XT-WS, New England Biolabs). We monitored amplification of DNA or RNA targets in real time using a fluorescent DNA-binding dye and calculated mean time-to-positive (Tp)^26^ across technical replicates (n ≥ 3) within a 60 minute time window (Figure 1b). The miniaturized format closely reproduced Tp for Bst-SS (Pearson r = 0.93; mean bias +0.24 min, 95% limits of agreement −5.6 to +6.0 min). For Bst-2.0-WS, Tp was correlated across platforms (r = 0.731, mean bias −0.44 min, 95% limits of agreement -22.0 to + 21.1) but more disagreement was observed at longer Tp (> 30 minutes, Extended Figure 1a).

### Rapid assay development yields a deployable MPXV diagnostic during an outbreak

Amid the 2025 clade IIb Mpox virus (MPXV) outbreak in Sierra Leone, we sought to test whether our screening platform could rapidly generate a field-deployable diagnostic. We selected a genomic region that was fully conserved across Sierra Leone outbreak genomes, highly conserved across clade IIb, and partially deleted in clade I, enabling clade-specific detection (Figure 2a, Extended Figure 2a).^27^ We designed 29 LPSs across this region and screened them against three target concentrations (10^2^, 10^3^ and 10^4^ copies per reaction [cp/rxn]) on the BioMarkX. Amplification success frequencies at the highest target concentrations were 58.6% (17/29) for Bst-SS, 65.5% (19/29) for Bst-2.0-WS, and 75.9% (22/29) for Bst-XT-WS. Amplification speed varied substantially across primer sets (Tp, 1.8– 38.3 min), demonstrating differences in performance across candidate primer sets. Performance was broadly consistent across Bst isoforms, with Bst-XT-WS modestly faster than Bst-2.0-WS and comparable to Bst-SS (Extended Figure 2b). We also assessed specificity of LPS and saw minimal nonspecific amplification in both non-template controls (water only) and reactions spiked with human genomic DNA (Extended Figure 2c).

**Figure 2:**
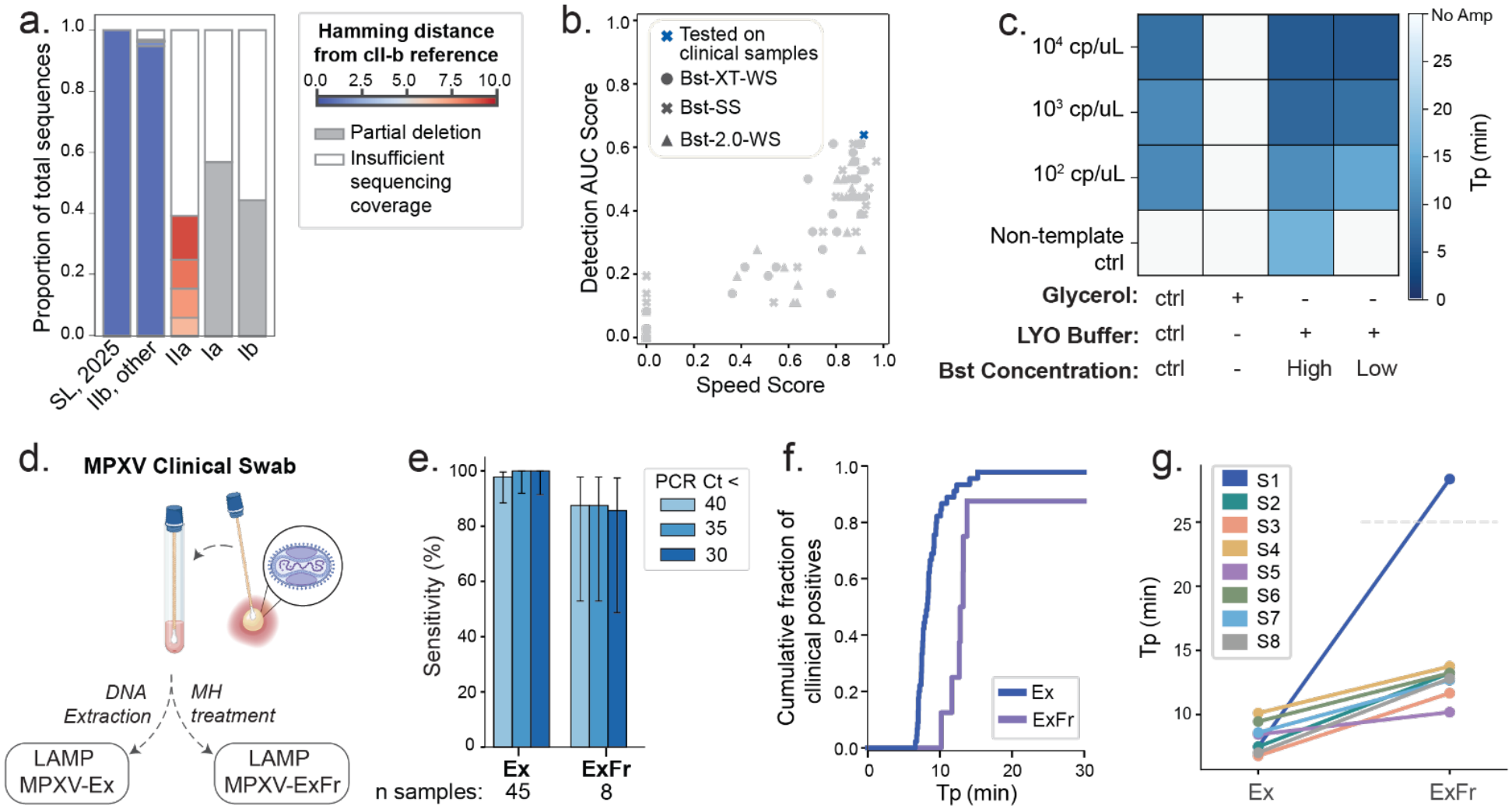
MPXV assay development and implementation on clinical samples. **(a)** Hamming distance between the selected MPXV Clade IIb LAMP target region and publicly available MPXV sequences. **(b)** Amplification speed score and detection AUC for all MPXV LPSs. The assay selected for further evaluation is colored in blue. **(c)** Lyophilization formulations screened for optimizing the LAMP MPXV assay. Formulations were tested on synthetic DNA at varying concentrations; amplification was observed for up to 30 minutes. **(d)** Schematic of MPXV clinical sample processing and LAMP testing workflow in Sierra Leone. Figure created in part with **BioRender.com. (e)** Clinical sensitivity of LAMP MPXV-Ex and MPXV-ExFr assays grouped by qPCR cycling threshold (Ct) values. Error bars indicate the 95% Wilson confidence interval; n per group annotated below. **(f)** Cumulative distribution of LAMP Tp for all MPXV clinical samples colored by MPXV-Ex and ExFr assays. **(g)** Paired Tp values for clinical samples tested with both workflows; dashed line indicates the 25-min positivity threshold for MPXV ExFr.

We developed a scoring framework that ranks LPS performance based on amplification speed and sensitivity across target concentrations. The speed score was derived from Tp at the highest concentration while the sensitivity score was measured as a normalized area under the curve of amplification success across replicates as a function of target concentration (Figure 2b, see Methods). We advanced the highest-scoring LPS for conventional-volume (10uL) validation with Bst-SS, where it achieved a limit of detection (LoD) of 100 copies per µL (cp/µL) within 30 minutes (Figure 2c).

We next addressed three practical barriers to deployment including reagent stability, sample preparation, and portable amplification and detection. To improve reagent stability and reduce cold-chain requirements for storage and transport, we explored lyophilization of the assay. Direct lyophilization of the glycerol-containing Bst-SS mastermix abolished amplification, consistent with loss of enzyme activity during drying. Removing glycerol,^28^ including lyophilization stabilizers,^29^ and tuning enzyme concentrations yielded a lyophilized assay that maintained sensitivity and amplification. The assay retained full activity for up to three weeks at ambient temperatures (25°C) and two weeks at field temperatures (33°C) (Extended Figure 2d).

To simplify sample preparation and eliminate the need for nucleic-acid extraction, we adapted the Hudson^30^ method for room temperature lysis and compatibility with LAMP, generating a Modified Hudson protocol (MH, see Methods). MH did not materially alter amplification kinetics at input volumes up to 30% of the reaction (Extended Figure 2e). Because MPXV clinical lesion swabs are typically stored in viral transport medium (VTM), we also tested MPXV DNA in MH mixed with VTM at a 1:5 ratio. Amplification remained robust at input volumes up to 30%, supporting direct detection in the combined MH–VTM matrix (Extended Figure 2e).

To enable portable amplification and detection, we transferred the optimized assay from standard laboratory instrumentation to the DxHub™ instrument, a compact isothermal heater and real-time fluorescence detector.^31^ On the DxHub, the LoD improved ten-fold, from 100 cp/µL to 10 cp/µL, likely due to the larger 34.5 µL reaction volume (Extended Figure 2f).

Clinical sample testing in Sierra Leone showed strong performance for the extracted (MPXV-Ex) assay. We evaluated the assay on lesion swabs from confirmed positive and negative cases during the ongoing Sierra Leone MPXV outbreak (Figure 1c, Figure 2d). We freshly extracted DNA from stored swabs and repeated the RADI FAST MPXV qPCR in parallel as the reference assay (see Methods). MPXV-Ex detected 97.8% (44/45) of confirmed MPXV-positive samples and 100% of high viral-load samples (Ct <35; Figure 2e), while maintaining 100% specificity (11/11) among confirmed negatives (Extended Figure 2g). All LAMP-positive samples amplified within 15 minutes (Figure 2f).

Extraction-free (MPXV-ExFr) field-testing retained high sensitivity and specificity while eliminating nucleic acid purification. We tested MPXV-ExFr directly on unextracted lesion swabs. The assay achieved 87.5% sensitivity (7/8) and 100% specificity (8/8) (Figure 2e, Extended Figure 2h). MPXV-ExFr amplified modestly more slowly than MPXV-Ex in paired samples (mean ΔTp = 4.2 min among amplifying pairs; Figure 2g), but detected all positive samples within 15 minutes. Metagenomic sequencing of tested MPXV genomes showed perfect alignment of the LAMP primer set in all but one LAMP positive sample (S5) with insufficient sequencing coverage to call nucleotides at all primer binding sites (see methods, Extended Figure 2j).

### Diversity-aware design identifies inclusive LASV primer sets

LASV provided a stringent test of whether our empirical platform could generate inclusive LAMP assays for a highly diverse viral pathogen. We directly measured how nucleotide diversity affected LPS performance using synthetic RNA targets derived from real genomes (Figure 3a, Extended Figure 3e).

**Figure 3:**
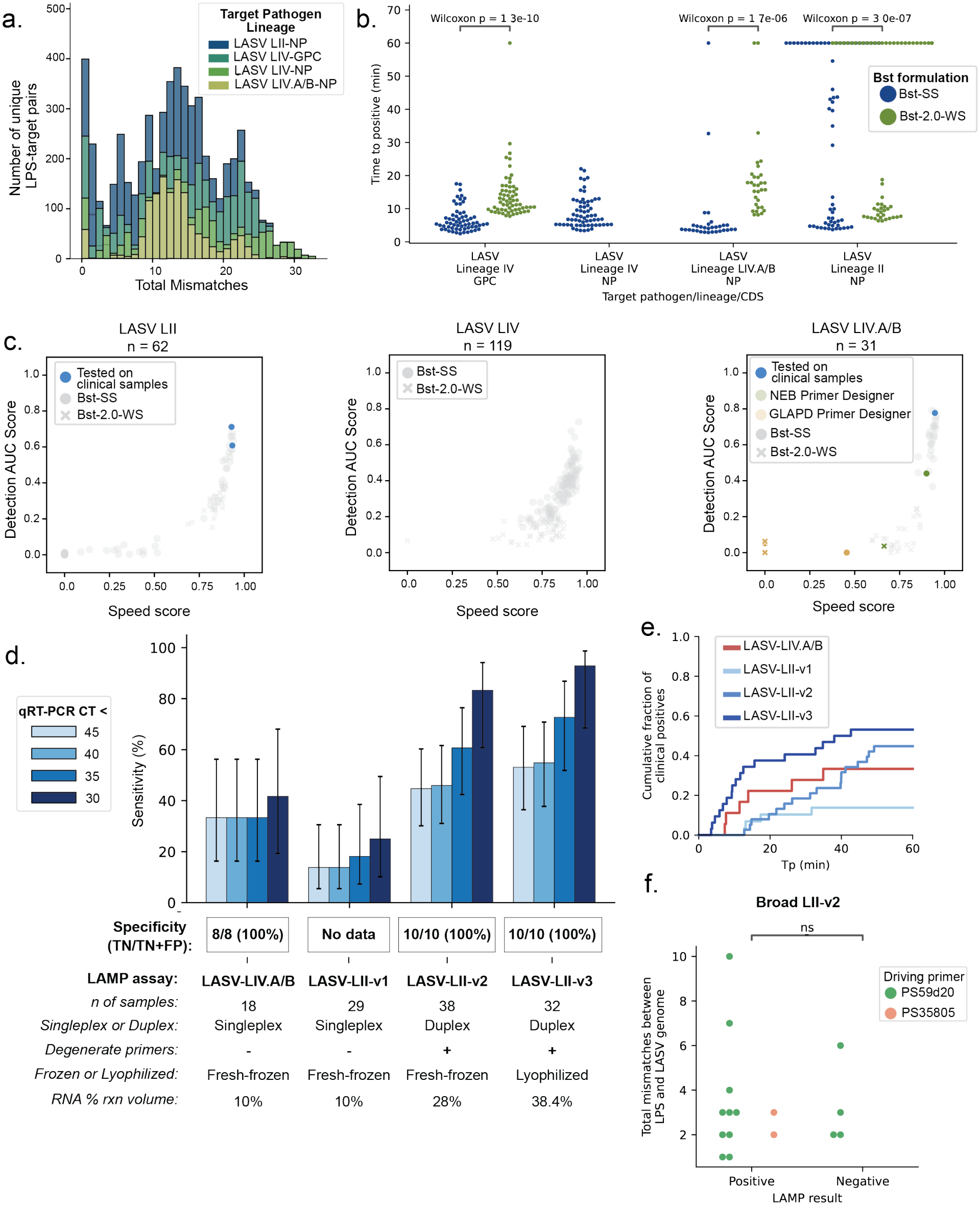
LASV clade-specific assay development and clinical validation. **(a)** Distribution of mismatches for all LASV LPS–target–Bst formulation pairs screened on the BioMarkX, colored by target lineage. (**b)** Tp for amplification of consensus LASV targets by LPS targeting LII, LIV, and LIV.A/B with Bst-2.0-WS and Bst-SS RT-LAMP enzyme formulations. *p*-values were computed using paired one-sided Wilcoxon tests. **(c)** Amplification speed score and detection AUC for LASV LPSs screened across lineages II, IV and IV.A/B; only LPS without non-template control amplification (i.e. specificity score = 1) are plotted. Assays shown in blue were selected for further evaluation. **(d)** Clinical sensitivity of LASV RT-LAMP assays stratified by qRT-PCR cycle threshold (Ct). Error bars indicate the 95% Wilson confidence interval. n per group, primer type, assay type and RNA added annotated below.**(e)** Cumulative distribution of Tp values for clinical LASV-positive samples tested with each RT-LAMP assay. **(f)** Total primer–target mismatches between LASV-LII-v2 primers and clinical LASV genomes derived from RT-LAMP-positive and RT-LAMP-negative samples. Student’s t-test; ns, not significant

We targeted LASV lineage II (LII) and lineage IV (LIV), which account for the majority of human infections,^32^ as well as sublineage IV.A/B, which is the most common strain in Liberia.^33^ We focused design on the glycoprotein precursor (GPC) and nucleoprotein (NP) coding regions of the S segment, which is more abundant than the L segment.^34^ Unlike MPXV, LASV exhibits substantial nucleotide diversity within lineages (Figure 3a). We therefore aligned all publicly available sequences for each lineage, identified the most conserved regions, generated lineage-specific consensus sequences, and densely tiled LPSs across those targets using the same design strategy as for MPXV (Figure 1a; Extended Figure 3a–d; Extended Table 1). This resulted in 62, 125 (GPC: 62, NP: 63) and 31 unique LPSs for LII, LIV and sublineage IV.A/B respectively. Each of these LPSs were evaluated on corresponding consensus and representative mutant targets (Extended Table 4). Mutant targets were selected by calculating nucleotide distance from consensus and randomly selecting genomes with low, moderate, and high distance (see Methods).

Across most LPSs, Bst-SS reverse transcription LAMP (RT-LAMP) was faster and more inclusive of sequence diversity than Bst-2.0-WS, so we advanced it for clinical testing (Figure 3b,c). We adapted our scoring framework to select candidate LPSs by balancing amplification speed and inclusivity across mismatched targets (Figure 3c; see Methods). Our empirically selected LASV-LIV.A/B LPSs also outperformed primer sets generated by existing design tools, including NEB LAMP Primer Design Tool^35^ which designs primers from a consensus sequence only and GLAPD^10^ which incorporates sequence diversity by designing primers from a multiple-sequence alignment (Extended Figure 4b).

We then asked whether the mismatch tolerance observed *in vitro* translated into sensitive detection of clinical LASV samples. We tested the LASV LIV.A/B assay on confirmed LASV-positive plasma in Liberia and the initial LASV-LII assay (LII-v1) on confirmed LASV-positive plasma in Nigeria (Figure 1c). We freshly extracted RNA from stored plasma and repeated the RealStar qRT-PCR in parallel with RT-LAMP as the reference assay.

Despite broad mismatch tolerance on synthetic targets, the initial LASV assays showed limited sensitivity on clinical samples. In Liberia, LIV.A/B assay detected 33.3% of confirmed positives (6/18, Wilson 95% CI 16.3-56.3) and remained negative in all confirmed negatives (8/8, Figure 3d). In Nigeria, singleplex LII-v1 detected 13.8% of confirmed positives (4/29, Wilson 95% CI 5.5-30.1); no confirmed negatives were available for evaluation, and non-template controls did not amplify (Figure 3d). The gap between strong *in vitro* mismatch tolerance and limited clinical sensitivity motivated further sequencing-guided optimization of the LASV assays.

### Sequence-guided redesign improves LASV-LII sensitivity and inclusivity

The limited clinical sensitivity of the initial LASV assays prompted us to examine the effects of sequence divergence at lower target abundance. We therefore measured the LoD of the LIV.A/B LPS across synthetic targets with increasing sequence divergence. Our results showed that while the perfectly-matched target had an LoD of 100 cp/µL, the most divergent target tested had an LoD of 10,000 cp/µL. This revealed that sequence divergence has a strong negative effect on analytical sensitivity (Extended Figure 4d).

We redesigned the LASV-LII assays along two complementary axes: sequence inclusivity and analytical sensitivity. To improve inclusivity, we first reduced primer–target mismatches by introducing degenerate bases at highly variable sites (>20% across the lineage alignment; see Methods). Degeneracy decreased mismatch burden and increased predicted amplification *in silico* without compromising LoD or specificity *in vitro* (Extended Figure 4e–j). We then used our screening pipeline to design additional LPSs specifically targeting LII genomes that the initial assays were predicted to miss. Combining the best sublineage LPS with each degenerate primer set yielded two duplex RT-LAMP assays, LII-v2 and LII-v3, with increased predicted inclusivity and comparable LoD on consensus targets (Extended Figure 4f; Extended Figure 5a,b).

To improve analytical sensitivity, we lyophilized the LII-v3 assay to free additional reaction volume for clinical sample input. The lyophilized assay improved LoD ten-fold. Lyophilization also supported assay stability under storage conditions relevant to field deployment, with performance maintained for up to 10 weeks at −20 °C, 2 weeks at 25 °C, and 1 week at 33 °C (Extended Figure 4l,m).

Sequence- and sensitivity-guided redesign substantially improved clinical detection of LASV-LII. We tested LII-v2 and LII-v3 on plasma samples from confirmed LASV cases in Nigeria and observed overall sensitivities of 45% (17/38; Wilson 95% CI, 30.1–60.3) and 53% (17/32; Wilson 95% CI, 36–69), respectively (Extended Table 2). Performance improved further in samples with higher viral loads: among samples with Ct <30, LII-v2 and LII-v3 achieved sensitivities of 83.3% (15/18; Wilson 95% CI, 61–94) and 92.9% (13/14; Wilson 95% CI, 69–99), respectively (Figure 3d). LASV RT-LAMP amplification remained rapid, particularly for LII-v3, which detected 76.5% (13/17) of positive samples within 30 minutes (Figure 3e). LII-v3 amplified more rapidly in paired samples (mean difference, 17.7 minutes; Extended Figure 5g), consistent with increased sample input and improved reagent stability during transport and testing.

Sequencing of clinical samples allowed us to ask whether residual detection failures still reflected primer–target mismatch. We performed unbiased RNA sequencing with viral enrichment^36^ on LASV-positive samples and assembled near-complete genomes (>70% unambiguous) for 40% (21/52) of samples that underwent both sequencing and LAMP testing (Extended Table 3). Among samples with complete sequencing coverage across the primer-binding sites, most amplified by LAMP (LII-v2, 12/16; LII-v3, 16/24; Extended Figure 6b,c). The association of both successful sequencing and LAMP detection with higher viral RNA abundance suggested that viral load and sample integrity contributed importantly to detection.

Residual LAMP failures were not explained by greater primer–target mismatch. Assuming that the better-matched LPS drives amplification within each duplex, we found no significant difference in total mismatches between LAMP-positive and LAMP-negative samples for either optimized assay (Figure 3f, Extended Figure 6d). These results indicate that sequence-guided redesign substantially improved coverage of LASV-LII diversity circulating in southeastern Nigeria in 2024–2025, while viral RNA abundance emerged as a major remaining constraint on clinical sensitivity.

### Pathogen-agnostic screening reveals determinants of LAMP primer activity

To identify general determinants of LAMP primer activity across pathogens, we set out to build a large pathogen-agnostic experimental dataset and interrogate it systematically. We first established measurement reproducibility, then examined how assay conditions affect amplification, whether individual primers and mismatch positions contribute disproportionately to performance, and how well conventional thermodynamic features capture these effects.

The resulting dataset spanned more than 100,000 LAMP reactions across a broad primer and template design space. It included more than 10,000 unique LPS–template pairs evaluated across two Bst formulations (Bst-SS, Bst-XT-WS) and multiple target concentrations for a total of 34,558 unique reaction conditions, each tested in 3–4 technical replicates (Extended Table 4). The dataset captured a wide range of primer–template mismatches, GC contents, melting temperatures, and predicted binding stabilities, including designs typically excluded by standard LAMP design algorithms (Figure 4a).

**Figure 4:**
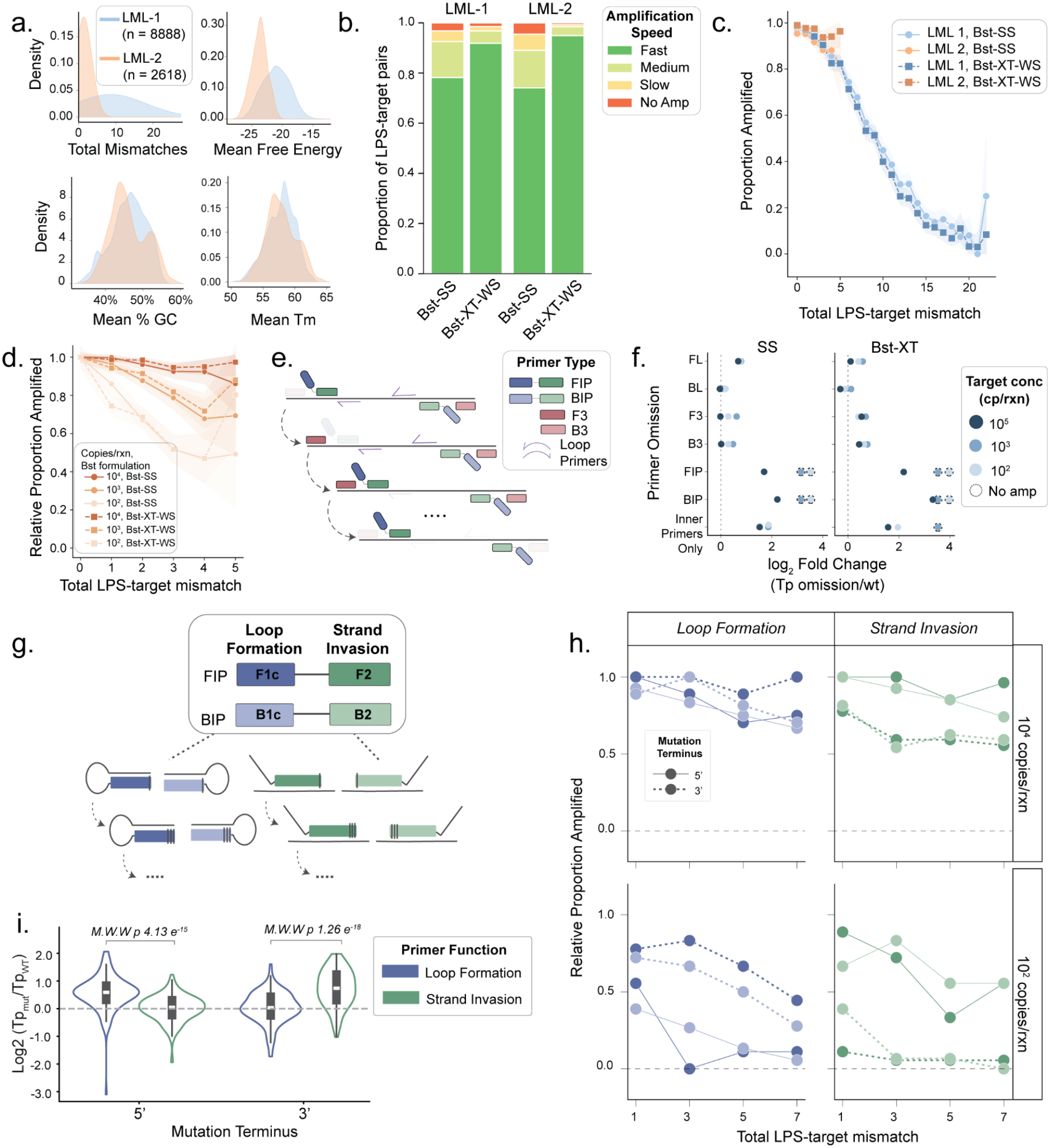
Large-scale LAMP data exploration and systematic evaluation. **(a)** Distribution of primer–target properties across the LML-1 and LML-2 datasets, including GC content, melting temperature (Tm), total primer–target mismatches, and mean primer binding free energy. **(b)** Amplification speed for LPSs screened against WT-1 and WT-2 targets using Bst-SS or Bst-XT-WS LAMP formulations categorized by Tp values. Fast (Tp < 15), Medium (15 ≤ Tp < 30), Slow (Tp ≥ 30) **(c,d)** Proportion of LPS–target pairs that successfully amplified as a function of total primer–target mismatches. Shaded ribbons show the 95% confidence intervals, n-bootstraps = 5,000. **(c)** Results for 10⁴ target cp/rxn, stratified by dataset and LAMP enzyme. **(d)** Results for the LML-2 dataset, stratified by target concentration and limited to LPS-target pairs that successfully amplify at the highest target concentration (10^4^ copies/rxn).(**e)** Systematic primer omission schematic. (**f)** Effects of removing individual primers on amplification success and speed (Tp) relative to the complete primer set. For reactions that did not amplify, Tp was imputed to 60. **(g)** Design of the position-specific systematic mismatch dataset. **(h)** Proportion of LPS–target pairs that successfully amplified for systematic mismatch constructs as a function of mismatch number and position within loop formation and strand invasion primers at 10² and 10⁴ cp/rxn. (**i**) Effects of mismatch position on amplification speed across loop formation and strand invasion primers. Box plots indicating the median and interquartile range.P values were calculated using two-sided Mann–Whitney U tests with Holm correction for multiple comparisons.

We created this dataset using a designed sequence library that captures sequence characteristics observed in real viruses. From a corpus of viral sequences,^37^ we designed 20 350-bp sequence blocks and concatenated them into two distinct 3.5-kb wild-type templates, WT-1 and WT-2 (Extended Figure 7a). We introduced controlled point mutations at higher and lower frequency ranges into WT-1 and WT-2, respectively, yielding 27 mutant templates spanning a range of sequence divergence (see Methods). We then densely tiled LPSs across each wild-type sequence and screened them against the corresponding wild-type and mutant templates, generating the WT-1-based LAMP modeling dataset (LML-1) and WT-2-based dataset (LML-2). The LML-1 LPSs (n = 404) were tested against a moderate target concentration only (10⁴ cp/rxn), while LML-2 LPSs (n = 376) were tested on a range of target concentrations (10^2^, 10^3^, and 10⁴ cp/rxn).

Measurements from the high-throughput platform were reproducible across technical replicates and independent runs. Replicate agreement was highest for rapid amplification and decreased primarily under slower, more stochastic reactions, including those with low target concentrations and high mismatch burdens (Extended Figure 8a, 8b). Bst-XT-WS amplified faster than Bst-SS but showed modestly greater variability at matched Tp (Extended Figure 8a). Independent retesting of 44 LPSs against WT-1 showed strong cross-run agreement for both formulations (Bst-SS Bland–Altman bias, −0.68 min; Bst-XT-WS, −1.78 min; Extended Figure 8d).

LAMP tolerated substantial primer–template mismatch, but this tolerance decreased as target concentration fell. When tested against perfectly matched targets at the highest target concentration, 70% of WT-1 and 66.4% of WT-2 LPSs amplified within 20 minutes (Figure 4b). When tested against mismatched targets at the same concentration, LPSs maintained high amplification success in up to eight total mismatches (Figure 4c). However, at lower target concentrations, sequence divergence had a greater impact on amplification performance (Figure 4d).

LPSs with similar total mismatch burdens differed substantially in amplification, motivating us to examine the roles of primer identity and mismatch position. Among LPSs with mismatches confined to a single primer type, mismatches in the inner primers were most likely to abolish amplification; specifically, a single mismatch in the 3’ base of F2/B2 and 5’ base of F1c/B1c abolished amplification (Extended Figure 7i). Loop-primer mismatches had the largest impact on amplification speed (Extended Figure 7h). Together, these patterns suggest that not all mismatches are equivalent and both primer identity and mismatch position shape LAMP performance (Extended Figure 7i).

To directly assess the contribution of each primer type, we systematically omitted individual primers from a fast-performing LPS (Figure 4e). Removing either loop primer (FL or BL) or outer primer (F3 or B3) left the LoD unchanged and only modestly delayed amplification (Figure 4f). In contrast, when removing either inner primer (FIP or BIP), amplification only occurred at the highest concentration and slowed down by approximately two-fold (Figure 4f). Remarkably, omission of all primers except for FIP and BIP supported amplification across all target concentrations tested with Bst-SS (Figure 4f), identifying the inner primers as dominant determinants of LAMP sensitivity and kinetics. We therefore focused our subsequent controlled mismatch experiments on the FIP and BIP inner primers.

We selected ten pre-tested LPSs spanning a range of primer-binding properties and WT-1 amplification speeds and systematically introduced mismatches into individual FIP or BIP subcomponents generating 100s of mutant LPS combinations (F1c, F2, B1c, or B2; Figure 4g; Extended Figure 7k). Mismatch number and target concentration again influenced amplification (Extended Figure 7l), but position exerted an additional strong effect. LAMP tolerated mismatches least well at the polymerase-extension termini of the strand-invasion primers (3′ ends of F2 and B2) and loop-formation primers (5′ ends of F1c and B1c) (Figure 4h). At 10⁴ cp/rxn, most primer–template pairs still amplified despite mismatches at these positions, whereas at 10² cp/rxn even a single mismatch frequently abolished amplification. Mismatches at these termini also delayed amplification kinetics significantly (Figure 4i; Extended Figure 7n).

Conventional primer-design features captured broad trends in LAMP activity but did not fully explain amplification performance. We calculated mean primer–template binding free energy, and total mismatch burden for each LPS–template pair. Both features predicted binary amplification across the full dataset (Extended Table 5), and mismatch burden correlated strongly with free energy (Extended Figure 7g). However, when we compared reactions within defined ranges of total mismatches, free energy lost substantial predictive power, particularly at lower target concentrations (Extended Figure 9a,b). Nonspecific amplification occurred too rarely in the BioMarkX dataset to support a comparable analysis of off-target activity (Extended Figure 7j).

Together, our large-scale screening and controlled primer experiments showed how target concentration, primer identity, and mismatch position shape LAMP performance. Conventional thermodynamic features captured broad trends but did not fully explain variation among designs with similar mismatch burdens. We therefore set out to test whether machine-learning models could better capture the sequence–performance relationships underlying LAMP activity.

### Machine learning enables predictive LAMP primer design

We designed our modeling approach to predict LAMP amplification speed across diverse targets from primer-target sequence and experimental context. Existing LAMP primer design models have largely focused on predicting whether amplification occurs rather than how quickly it proceeds. Additionally, they rely on sequence-derived descriptors such as melting temperature and GC content, which summarize primer properties without explicitly representing nucleotide-level primer–target interactions.^18,20,38^ We therefore evaluated whether combining nucleotide sequences with thermodynamic information could improve prediction across primer sets, experimental conditions, and pathogen targets.

We compared three model families that differed in how they represented LAMP primer–target interactions. Within the tabular family, we evaluated TabPFN^39^ and CatBoost^40^ against a random-forest baseline using calculated thermodynamic and assay-level features. For sequence modeling, we adapted Lyra, a neural architecture designed for efficient modeling of biological sequences, to learn representations directly from aligned LAMP primer–target sequences^41^ and compared to transformers.^42^ Fusion models combined predictions from Lyra or transformer sequence representations with predictions from the tabular models (Figure 1d).

We trained our models using three experimental datasets and organized evaluation by sequence-defined blocks to limit data leakage. The datasets comprised LML-1, LML-2, and the Systematic dataset of controlled inner-primer mismatches. We partitioned LML-1 and LML-2 into 20 sequence-defined experimental blocks, used 19 for model development and out-of-fold evaluation, and reserved one as an internal test set; the Systematic dataset was used only for training. We assigned non-amplifying replicates the assay endpoint (Tp = 60 min) and averaged Tp across replicates within each reaction condition. This provided a common prediction target for conditions in which all, some, or none of the replicates amplified.^43^

We evaluated whether the fixed-fusion model could distinguish amplification performance among LPSs with the same mismatch burden. Such comparisons could help prioritize designs for diverse pathogens, where mismatches may be unavoidable. Ranking performance was strongest among LPS–target pairs containing 0–4 mismatches, but the model retained ranking ability within groups with identical mismatch counts across much of the range tested (Figure 5e). The models therefore captured differences in amplification performance beyond total mismatch burden. It also retained predictive ability across Bst formulations and target concentrations, with the strongest performance at 10,000 cp/rxn and for Bst-XT-WS (Extended Figure 9c).

**Figure 5:**
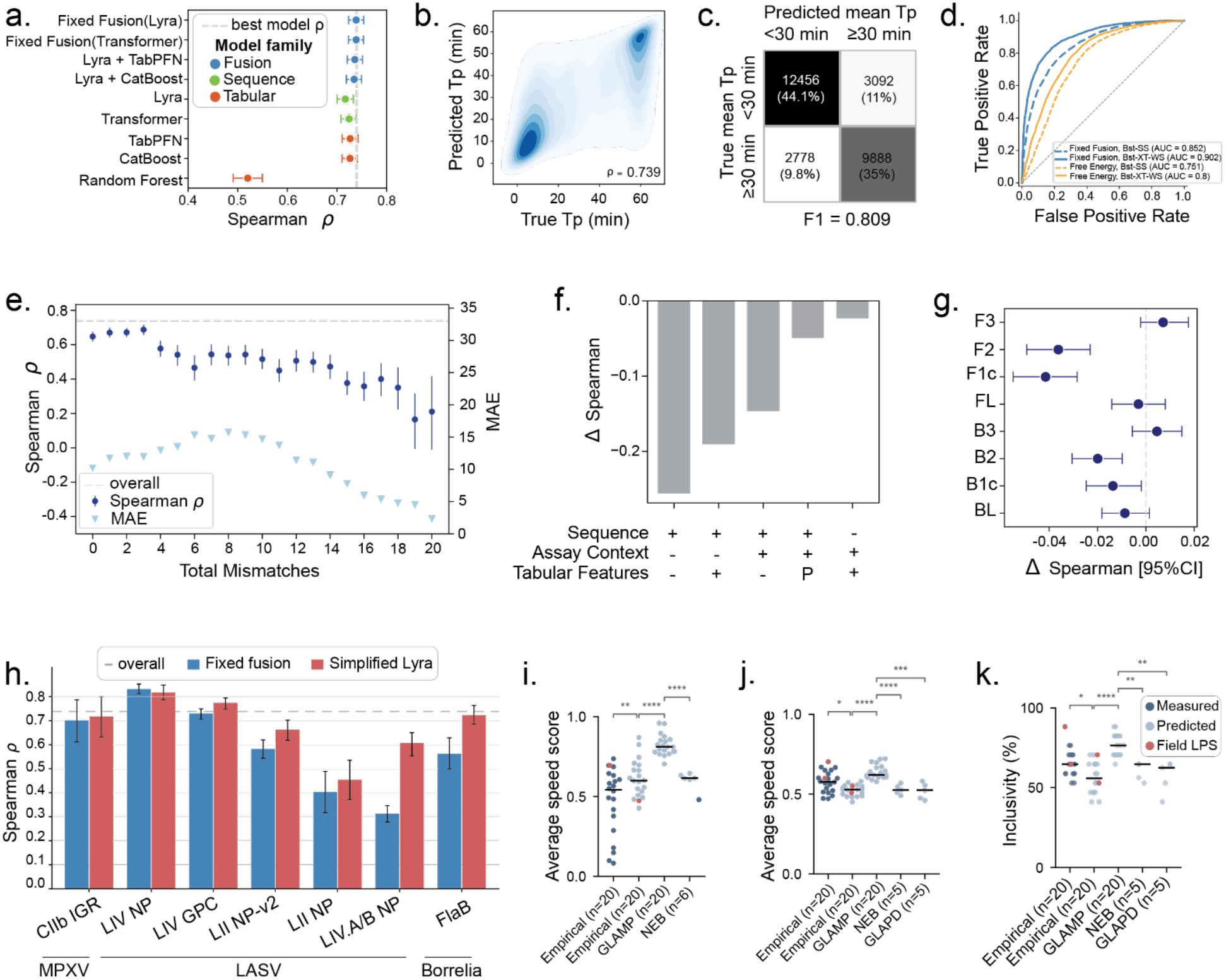
Modeling LAMP performance. **(a)** Spearman correlation coefficient with 95% CI (bootstrap, n = 2000) for tabular models (red), sequence-based model lyra (green), and fusion models (blue). **(b)** Two-way KDE plot of true time to positive, censored at 60 minutes, and predicted time to positive for the LML-1 and LML-2 datasets, based on out-of-fold predictions for all blocks. **(c)** Same data as b, shown as contingency table for binary outcome of amplification within 30 minutes **(d)** Receiver operator curve for binary amplification prediction based on mean free energy of primer-target binding for all primer pairs with Bst-SS (teal) and Bst-XT-WS (orange), compared to machine learning binary prediction of amplification **(e)** Best model (Lyra+TabPFN+CatBoost) Spearman coefficient and mean absolute error [minutes] binned by total mismatches, compared to Spearman coefficient for dataset overall (dashed grey line)**. (f-g)** Feature ablation experiments, quantified by change in Spearman coefficient compared to the best model (Lyra+TabPFN+CatBoost) for architecture ablations. (f) and individual primer type sequence ablations (g) P = partial ablation where only mismatched position is ablated. **(h)** Model transfer Spearman coefficient pathogen-specific datasets for Mpox, Lassa virus, and relapsing fever *Borrelia,* compared to Spearman coefficient for best fixed-fusion model on original dataset (dashed grey line) for the fixed-fusion model (blue) and Simplified Lyra model (red) for improved generalizability. **(i-k)** Comparison of GLAMP designs with empirical and existing design tools. Average speed score across 10², 10³ and 10⁴ copies/rxn for MPXV primer sets with Bst-SS (i) and Average speed score (j) and inclusivity (k) of primer sets designed against LASV LII-NP at 1e6 copies/rxn with Bst-SS. Speed score is 1 − Tp/60. Inclusivity is the percentage of target sequences predicted to amplify within 30 minutes. ns, not significant; *p < 0.05; **p < 0.01; ***p < 0.001; ****p < 0.0001

We next explored whether model learning aligned with our empirical findings of LAMP kinetics. To understand what features were driving model predictions, we performed a feature-ablation analysis. Ablating assay context (target concentration and Bst formulation) and thermodynamic features individually had the greatest impact on ranking performance (Figure 5f). Ablating nucleotide sequence alone or individual thermodynamic features had minimal effect (Extended Figure 9f). Within a primer set, the sequences and thermodynamic features of FIP (F2, F1c) and BIP (B2, B1c) only had the greatest impact on prediction, consistent with our data and existing literature identifying these two primers as the strongest determinants of amplification performance (Figure 5g). Furthermore, the model predicted reduced amplification activity for mismatches at the same functionally important termini identified in our systematic experiments. (Extended Figure 7o).

The training dataset had higher stochasticity in amplification performance at high mismatch burdens and low target concentrations (Extended Figure 8a). Similarly, LAMP clinical sensitivity declined at lower viral loads (Figure 2e, Figure 3d). To understand model predictions in this setting, we observed prediction accuracy as a function of amplification consistency across technical replicates. The fixed-fusion model ranked LPS-target pairs more accurately when all technical replicates amplified than when only a subset amplified (Spearman ρ = 0.55 and 0.28, respectively; Extended Figure 8c). This result highlights that challenging reaction conditions remain an important source of prediction uncertainty.

Finally, we tested whether our model would be useful for ranking LAMP assays targeting real pathogen genomes. We tested model generalizability across our previously generated MPXV and LASV libraries. On the MPXV DNA dataset, which contained no primer–target mismatches, the model ranked LPS performance across varying target concentrations with accuracy approaching that observed during internal evaluation (Figure 5h). The highly divergent LASV dataset was more challenging: performance was poorer overall but varied substantially among subassays. Ranking approached internal performance on Lineage IV, but remained poor for Lineage II and IV.A/B subassays (Figure 5h). The LASV experiments used RNA targets at 10^6^ cp/rxn and Bst-2.0-WS formulations, conditions absent from the training data. Differences in sequence diversity and experimental conditions therefore complicate attributing the lower LASV performance to sequence divergence alone.

We asked whether our model could additionally be used to design LAMP assay for emerging bacterial pathogens, despite being trained exclusively on virus-like sequences. To test this, we generated a new dataset of tiling LAMP primer sets targeting the *flaB* gene of relapsing-fever *Borrelia* and evaluated model performance on these sequences (Extended Figure 9e). The fixed-fusion model achieved a Spearman correlation of 0.58 on the *Borrelia* dataset (Figure 5h). Together with the MPXV results, these experiments showed that a model developed primarily on synthetic sequence data could transfer to previously unseen viral and bacterial targets.

We next explored whether a simpler architecture might generalize better to real pathogen targets. A simpler architecture could offer two benefits: reduced overfitting from our training sets and lower computation costs. We therefore created Simplified Lyra, a simplified architecture built from components of our final model (see Methods). Simplified Lyra performed similarly or improved ranking for all pathogen datasets (Figure 5h). Notably, Simplified Lyra successfully ranked performance of perfectly matched LPS across all transfer datasets (Extended Figure 9h), whereas fixed fusion struggled to rank perfectly matched LPS across most LASV subassays and on *Borrelia*. However, fixed fusion produced Tp estimates that were closer to the observed values (Extended Figure 9g). Together, these results suggest that performance within designed sequence libraries and generalization to native pathogen sequence space are not identical and in some transfer settings architectural simplification can improve ranking and efficiency.

As the first ML model for LAMP to train on different Bst formulations, we sought to understand how both performance and prediction varied across formulations. This analysis informs whether models need to be re-trained as new commercial Bst products are developed. Unexpectedly, models trained only on Bst-SS data ranked Bst-XT-WS reactions more accurately than they ranked SS reactions themselves across datasets and architectures. On MPXV, Spearman increased from 0.666 to 0.747 for Simplified Lyra and from 0.667 to 0.727 for fixed fusion; for LML out-of-fold evaluation, Spearman increased from 0.632 to 0.756 and from 0.657 to 0.747, respectively (Extended Figure 9i). These results suggest that the chemistry used to generate training data can influence both what the model learns and how well those relationships transfer across reaction conditions. Greater reaction-level variability in Bst-SS may limit prediction within that chemistry even when it contains sequence–performance relationships that transfer to Bst-XT-WS.

To translate our predictive models into a practical assay-design workflow, we built GLAMP, a tool that automates LAMP primer design and candidate selection. Users upload an alignment of target genomes, and the tool rapidly generates thousands of candidate LAMP primer sets, ranks them using a composite score predicting amplification speed across all targets, and provides downloadable primer sequences for the top-ranked candidates. We selected Simplified Lyra as the underlying model for GLAMP, given its improved generalizability and ability to evaluate the same number of designs approximately 28X faster (GPU Simplified Lyra : 4 min, fixed-fusion: 115 min, Extended Figure 9j). Across pathogens, GLAMP generated candidate primer sets predicted to be faster and more inclusive (Fig 5i-k, Extended Fig 9k-m) than either empirical designs from this paper or designs with existing tools (NEB PrimerDesign, GLAPD). GLAMP thus translates pathogen genome alignments directly into prioritized LAMP primer sets.

## Discussion

We developed a framework that integrates empirical screening and machine learning to accelerate the development of LAMP diagnostics for any pathogen. Our high-throughput platform enabled rapid screening and selection of candidate assays for clinical detection of two major public health threats: MPXV which has caused recurrent outbreaks since 2022 and LASV, an endemic pathogen whose extensive genetic diversity has historically complicated diagnostic development. Our platform also enabled generation of a large-scale pathogen-agnostic dataset spanning a range of sequences, target-primer mismatches, reaction chemistries, and target abundances, all factors known to influence LAMP amplification. We leveraged these data both to systematically evaluate our current understanding of LAMP and to train a machine learning model that predicts primer performance while accounting for pathogen sequence diversity. Together, these advances establish GLAMP, a tool that designs and prioritizes LAMP primers for evolving pathogens.

During the 2025 Clade IIb Mpox outbreak in Sierra Leone, our approach enabled quick progression from sequencing of cases to a sequence-informed LAMP assay. Field-testing of the candidate LAMP assay detected MPXV directly from lesion swabs within 15 minutes on a toaster-sized device. This highlighted LAMP’s portability and flexibility for rapid, direct-from-sample detection during outbreaks.

We show that some LAMP primer sets tolerated up to 15 primer–target mismatches, extending previous findings on mismatch tolerance^14^ and highlighting LAMP’s positioning for diagnosing highly diverse pathogens. However, broad mismatch tolerance did not translate into real-world clinical sensitivity, and target abundance emerged as a major constraint on detection. LAMP detection improved substantially at higher viral loads, while mismatch burden did not significantly differ between LAMP-positive and LAMP-negative samples. This may reflect variation in both viremia and specimen integrity across clinical samples. A better understanding of LASV viremia and tissue tropism throughout infection could help define compartments when nucleic-acid detection is most informative and when complementary diagnostic approaches could add value.^24^

Our large pathogen-agnostic dataset yielded key mechanistic insights into LAMP. We demonstrated that the effects of primer-target mismatches became more pronounced at lower target concentrations. Primer identity also played an important role in LAMP with FIP and BIP alone supporting amplification. Critically, mismatches at functionally important termini involved in strand invasion and loop formation disproportionately impaired amplification. These findings extend established knowledge of inner primer function^44^ and provide a foundation for designing LAMP assays that accommodate pathogen sequence diversity.

We leveraged our large-scale experimental dataset to train a machine-learning model for *in silico* prediction of LAMP primer performance. Importantly, predictive performance extended beyond internal validation to external datasets derived from real pathogen genomes. Successful ranking of perfectly matched MPXV primer sets suggests that the model captured sequence-dependent features beyond primer-target complementarity while generalization to relapsing fever Borrelia demonstrates transfer beyond virus-like sequences. LASV presented a distinct challenge because several of its experimental conditions were absent from training, yet the model retained predictive ability that improved with a simplified architecture. Together these findings establish a framework for moving LAMP primer design beyond conventional heuristics towards a data-driven, predictive approach that generalizes across pathogens.

Our study has several limitations. Nonspecific amplification, a critical challenge in LAMP diagnostics, occurred too rarely on our platform to support predictive modeling of these events, potentially due to the small reaction volumes (9nL). To address this limitation, candidate primersets could be paired with sequence specific probes or CRISPR-based detection to improve assay specificity.^45^ Our training dataset did not explore other variables known to affect LAMP sensitivity and specificity, including primer ratios, cation concentrations, reaction temperature, and host nucleic acid background. Future work could measure and model the combinatorial effects of these variables using our high-throughput system. Importantly, the pathogen datasets evaluated on clinical samples were generated through our empirical screening pipeline rather than the final ML-guided GLAMP pipeline. Integrating prospective experimental validation with iterative model refinement could progressively improve predictive performance across diverse pathogens and reaction conditions.

Limited access to healthcare facilities can contribute to under-detection of infectious disease outbreaks, hindering public health intervention and access to care for affected individuals.^46^ Reliance on centralized testing can delay diagnosis and patient isolation, particularly during outbreaks of highly transmissible pathogens.^47^ Decentralized diagnostics can help overcome these challenges by bringing testing directly to affected communities, enabling earlier detection and improving public health interventions. Despite these potential benefits, development of point-of-need diagnostics remains slow even when outbreak genomes are readily available. GLAMP addresses this gap by accelerating the design of adaptable LAMP assays that can be integrated into simple portable workflows. By bringing molecular detection closer to affected communities, we envision GLAMP enabling earlier diagnosis and more effective outbreak response.

## Methods

### LAMP amplicon region selection and primer design

#### LASV

All publicly available high-quality sequences from NCBI virus (host = human, fewer than 10 ambiguous bases, > 70% complete) were downloaded and aligned to the Pinneo sequence CDS for GPC (KM822128.1_gene_1) and NP (KM822128.1_gene_2), trimmed, and filtered by lineage to generate lineage-specific alignments for each CDS. In order to select the best target amplicon regions, two criteria were used. First, the mean identity across a window of the desired amplicon size (cladeII-NP, cladeII-NP-v2, GPC, and NP: 200 bp; Lib-S: 450 bp) was calculated for all possible windows in the alignment. Second, ADAPT^37^ was run with the minimize guides objective (design.py sliding-window fasta [input fasta] --obj minimize-guides -gl 200 -w 200 -gm 3), with the idea that a 200bp guide can approximate a LAMP primer set, which consists of approximately 200bp of consecutive primer-target binding regions. The region with the highest identity/or the lowest number of guides needed to cover all sequences in the alignment was selected for each target lineage. (Extended Table 7)

Once the target amplicon was selected, LAMP primer sets were designed to tile across the consensus sequence. The following parameters were used for all primer sets, a new primer set was designed every 2 bp for 12 frames across the target sequence:

| **Primer type** | **Primer length** |
|---|---|
| F3/B3 | 20 |
| F2/B2 | 24 |
| F1c/B1c | 24 |
| FL/BL | 24 |
| **Primer-primer gap** | **Gap length** |
| F3-F2 / B3-B2 | 4 |
| F2-FL/B2-BL | 0 |
| FL-F1c/BL-B1c | 0 |
| F1c-B1c | 10 |

Mutant targets were selected by calculating the distance (ie number of nucleotide differences) between each genome and the consensus for the target region. Genomes were binned by number of differences and a sequence was selected randomly from each bin. The number of mutant targets desired, and therefore the number of bins, was determined by the architecture of the BioMark chip in order to optimize experimental efficiency.

#### Sequence optimized primer design

To design the sublineage primer sets used in the duplex LAMP assays, we clustered the MSA for LII NP and GPC gene, respectively, with a 90% identity threshold and using the heuristic of no more than 2 mismatches per primer, we predicted which clusters would be amplified by our cladeII-NP-PS59d20 and cladeII-NP-PS26d20 degenerate primer sets. We found that the major cluster of sequences amplified with our primer sets, but the remaining clusters were missed. We selected the next two largest clusters and used those sequences to generate a consensus sequence for two target regions, one on the NP and one on the GPC (Extended Figure 3d). For the NP target region, we designed and screened tiling primers with the BioMarkX, selected the top candidate based on speed and inclusivity, and incorporated it into the duplex primer set Broad-LII-v1.1 For the GPC region, rather than performing an empirical screen, we predicted the inclusivity in silico (no more than 2 mismatches per primer), tested the top eight candidates on IVT-RNA, and incorporated the best performing candidate into Broad LII-v2.

#### Mpox

Target region for MPXV was designed as reported here.^31^ Briefly, Mpox genomes were retrieved from NCBI (TaxID 10244) with sequence length ≥180,000 bp and collection date ≥2022-01-01 (downloaded 2025-02-07). From these, 50 random genomes each from Clade IIb lineage B.1 (target set), Clade Ia and Clade Ib (non-target sets) were chosen. (Extended Table 7)

#### Borrelia dataset design and empirical data generation

In order to design a set of LAMP primers to amplify relapsing fever (RF) Borrelia, we first reviewed the literature for commonly targeted genes that distinguish between RF Borrelia and other Borreliaceae; we identified the 16S rRNA, 89 23S rRNA, 89 flaB, 157 and glpQ157 as common targets. We next searched NCBI nucleotide for sequences labeled with each of these gene names and species B. crocidurae, the RF Borrelia species most commonly identified in Senegal. As a comparison, we also searched for sequence labeled with species B. miyamotoi, the RF Borrelia species that circulates in the Northeastern United States and one of the most studied causative agents of tick-borne relapsing fever (TBRF). We chose to avoid the 16S and 23S genes as there are very few differences between the Borrelia and Borreliella sequences and therefore a diagnostic assay designed in this region would likely not discriminate between the two genera, which have very different clinical implications. We chose to continue with flaB as it had the most sequences available for B. crocidurae.

We performed a multiple sequence alignment (MSA) of all available flaB sequences for the three target species in B. crocidurae, B. hispanica,and B. parkeri and selected the most conserved 300 bp window of the gene. We found four unique sequences of this 300bp region among all sequences in the MSA; we screened all LPS against the consensus for the region and the four unique target sequences, two derived from B. hispanica and one each derived from B. crocidurae and B. parkeri. We designed LPS tiling across the consensus sequence, with a new F3 every 2 bp.

#### Modeling dataset

The virus-agnostic target design approach was adapted from Metsky et al. 2022.^37^ We first performed a principal component analysis of dinucleotide frequencies for all vertebrate viruses previously calculated^30^ using scikit-learn (Extended Fig 7a). To account for variable viral genome length, dinucleotide frequencies were standardized with StandardScaler and PCA was performed; twenty coordinates were randomly selected from the first three components in order to generate sequence blocks. Code available at https://github.com/zclevine/LAMP_ML_analysis/blob/28f43db9fad22b5736cbf927e737cb5c33831093/WT_target_generation.

We next generated mutant targets with different mutation frequencies (LMLv1: [0.01,0.03,0.04,0.05,0.06,0.07,0.1], LMLv2: [0.01, 0.015, 0.02]) and mutation_densities ( both datasets: [0.5,0.8,1]) for a total of 27 mutant targets (LMLv1: 21, LMLv2: 6). First, the position of SNPs in each mutant was determined based on the mutation frequency and density. Then, each SNP position was mutated from the existing base with a transition to transversion ratio of 3:1. (Extended Table 8)

Finally, we tiled primers across the WT sequence designing primers tiling across the wild-type target sequence with a new F3 every 4 bp. The primer length for each primer was randomly picked from a normal distribution between 15-25, centered at 20bp. We filter out any resulting primer set with extreme GC (<20% or > 80%). We randomly selected the desired number of LPS with a preference for LPS that were within a 350bp subsequence block, rather than spanning between two blocks.

### Calculation of thermodynamic features

Features of LPS-target binding were calculated using the calculate_bindings.py script. Mismatches were counted; degenerate bases were handled using standard IUPAC code. Free energy of primer-target binding was calculated for each primer in the LPS using the RNAduplex packages with DNA parameters. Melting temperature was calculated with the primer3.calc_tm using the Santa Lucia method.

### Nucleic acid preparation

Custom FIP, BIP, FL, BL, F3 and B3 primers were procured (IDT, STD desalting) in lab-ready (100uM in IDTE, pH 8.0) or lyophilized formats that were later resuspended to 100uM in IDTE buffer(IDT, #11050109). Primers were combined to create a 10X mix (FIP/BIP 16uM, FL/BL 4uM, F3/B3 2uM) and stored as single-use aliquots in -20°C.

Target dsDNA was designed and acquired from Twist Bioscience in a lyophilized format. Target was resuspended to 10 ng uL^-1^ with EB buffer or water. Single-use aliquots at a working stock of 10^10^ copies uL^-1^ were prepared and stored at -20°C until ready for use.

RNA targets were prepared via in vitro transcription (IVT) of synthetic dsDNA targets using the HiScribe® T7 High Yield RNA Synthesis Kit (NEB, # E2040S) by following the manufacturer protocol. Briefly, 10mM dUTP, 5mM DTT, 1x T7 RNA polymerase mix (10x) and 5μL of synthetic DNA were combined and reactions were incubated at 37°C overnight. Then, 2μL of dsDNAse (NEB, #M0303) was added and incubated for 15 minutes at 37°C ssRNA. Clean up was performed using the RNAClean XP RNA cleanup reagent (Beckman Coulter, #A63987) and quantified using Qubit hsRNA kit (Invitrogen, #Q32852) and/or the Agilent High Sensitivity RNA ScreenTape (Agilent, #5067), and stored at 1e12 copies/uL. Single use aliquots were prepared at 1e11 copies /μL and stored for no more than 1 year at -80C.

### Lyophilization of LAMP assays

For lyophilized formats, glycerol-free compositions of Bst DNA Polymerase, SuperScript IV Reverse Transcriptase and RNaseOUT recombinant ribonuclease inhibitors were used in place of the pre-made SSIV LAMP mastermix. For LASV-II-v2.1, mastermix was generated by combining 1x LYO Buffer (HEPES pH 8.0 29mM, d-Mannitol 150mM, Sucrose 5% w/v), 1M Betaine, 1.4mM dNTP (New England Biolabs, #N0447S), 1x LAMP reaction buffer, 5uM SYTO9, 0.24 U/μL Lyo-ready Bst DNA Polymerase (Invitrogen, #A56655), 1U/μL SuperScript IV Reverse Transcriptase (Invitrogen, #18090010) and 0.15 U/μL RNAseOUT RNase Inhibitor (Invitrogen, #10777019). For MPXV-cIIb, mastermix was generated similarly with minor changes: 0.12 U/μL Lyo-ready Bst DNA polymerase, 0.35 uM SYTO9. 34.5μL or 69μL of each mastermix was dispensed into 96 well plates or 8-well strip tubes. Subsequently, the plates/tubes were submerged in liquid nitrogen for ∼20 seconds for snap-freezing. Plates/tubes were kept open and placed in the Labconco lyophilizer set to -50C, <0 mBarr for 16 - 24 hours. Plates/tubes were then removed from the lyophilizer and placed in vacuum-sealed desiccant-containing mylar bags and stored in -20°C until ready for use.

### LAMP reactions

LAMP reactions were carried out in either the miniaturized format on the BioMarkX, the standard format on a qPCR machine (QuantStudio 6 or LightCycler 96) or a scaled up format on the DxHub device. All LAMP reagents and primers were stored and prepared in a dedicated clean room. Target was exclusively handled in a dedicated pre-amplification target hood.

#### BioMark Reactions

In the BioMarkX, the reaction conditions were SuperScript IV RT-LAMP Master mix (Invitrogen, #A51802), WarmStart RT-LAMP master mix (New England Biolabs, #M1708S), or Bst-XT-WS enzyme/Isothermal Amplification buffer (NEB, #M9204S) with 100 mM MgSO4 (NEB #B1003S) 10 mM dNTP Mix (NEB #N0447) per manufacturer protocol, SYTO9 at 5uM, ROX passive reference dye (Invitrogen, #12223012) at 1X, FIP/BIP: 1.6uM, F3/B3: 0.2 uM, FL/BL 0.4uM. The assay loading reagent and sample loading reagent (Standard Biotools) were added to make the reaction mix compatible with the microfluidics. Each BioMarkX reaction chamber contained 1e2 to 1e6 copies of synthetic target (except for the non-template control wells, where the target volume was replaced with H2O). A positive control assay targeting m13mp18 ssDNA (NEB) at 1e4 copies/rxn was included to monitor for run success. Device temperature was set to 65°C and fluorescence was recorded every minute for a period of 60 minutes.

#### qPCR Reactions

Reactions in the qPCR device were performed with wet or lyophilized formulations of the LAMP assay. Wet formulation was performed with SuperScript IV RT-LAMP Master mix (Invitrogen, #A51802) or WarmStart RT-LAMP master mix (New England Biolabs, #M1708S) at 1x final concentration, SYTO9 at 5uM, ROX passive reference dye at 1x and primer mix at 1x (FIP/BIP: 1.6uM, FL/BL: 0.4 uM, F3/B3 0.2uM). Lyophilized LAMP was performed by rehydrating pellets with 10X primer mix (Final concentration FIP/BIP: 1.6uM, FL/BL: 0.4 uM, F3/B3: 0.2uM), synthetic target and water to pre-defined volumes. Technical replicates were ran by distributing each reaction into 3 wells of 10uL. Device temperature was set to 65°C and fluorescence was recorded every minute for a period of 60 minutes.

#### DxHub Reactions

Reactions in the DxHub were performed with wet or lyophilized formulations of the LAMP assay. Wet formulation was performed with SuperScript IV RT-LAMP Master mix (Invitrogen, #A51802) at 1x final concentration, SYTO9 at 0.35uM, primer mix at 1x (FIP/BIP: 1.6uM, FL/BL: 0.4 uM, F3/B3 0.2uM) and synthetic target. Lyophilized LAMP was performed by rehydrating pellets with 10X primer mix (Final concentration FIP/BIP: 1.6uM, FL/BL: 0.4 uM, F3/B3: 0.2uM), synthetic target and water to 34.5uL; 30 µL of the rehydrated mixture was transferred to the device-compatible tube for the final reaction in the DxHub device. Device temperature was set to 65°C and fluorescence was recorded every 20 seconds for a period of 60 minutes.

### RT-LAMP analysis

RT-LAMP reactions on the BioMarkX were analyzed with a custom script, available at https://github.com/zclevine/LAMP_ML_analysis/blob/28f43db9fad22b5736cbf927e737cb5c33831093/BioMarkAnalysisLASV_FINAL.py. Occasionally, flow through microfluidics channels in the BioMarkX can be blocked during loading; we used the ROX passive fluorescence to evaluate for blocked channels and excluded primer set or target well where more than half of the associated reaction chambers had a low ROX value (below mean - 3*std_dev for the run at time 1). SYTO9 fluorescence (FAM channel) was min-max normalized; for each reaction chamber, we subtracted the baseline fluorescence (mean over the first three time points) and divided by the maximum fluorescence across the whole IFC/run.

A reaction was considered to have successfully amplified if the maximum normalized fluorescence (at any time point) was at least 0.2 (i.e. 20% of the maximum signal for the entire IFC). For all chambers that successfully amplified, normalized fluorescence data was fit to a generalized logistic function^26^ y(t) = a + (k - a) / (1 + np.exp(-b * (t - m))) using scipy.optimize curve_fit.

For each curve first, the coefficient of determination was calculated. If the coefficient of determination was less than 0.9, the fit was considered unsatisfactory and rejected.

For all chambers with successful amplification and curve fit, we calculated the time to positive (Tp) as follows: Tp = m - 2/b, where b is the maximum slope of the curve and m is the time where the maximum slope, i.e. maximum amplification speed, is achieved. Otherwise, the Tp was set to 60. Reactions were performed in triplicate and the mean Tp was calculated from the replicates (excluding the imputed values, i.e. 60).

For each LPS, a speed score was calculated based on the mean Tp for the consensus sequence, i.e. the target sequence that was an exact match for the primers:

Speed Score = Mean Tp(consensus seq x LPS) / 60

A specificity score was calculated based on the mean Tp for the non-template control (NTC), nuclease free water:

Specificity Score = Mean Tp(NTC x LPS) / 60

If the NTC did not amplify, the Tp values were imputed to 60 and therefore the LPS was assigned a perfect specificity score of 1.

An inclusivity score was calculated by determining the area under the detection curve. For MPXV, we plotted the cumulative proportion of reaction that were amplified (y-axis) at or before each time point (x-axis, minutes) across all tested target concentrations (1e1, 1e2, 1e3, and 1e4 copies/rxn) and calculated the area under the curve. For LASV, we plotted the cumulative proportion of reactions that were amplified (y-axis) at or before each time point (x-axis, minutes) across the WT and all mutant targets at a single target concentration (1e6 copies/rxn) and calculated the area under the curve.

Finally, a meanscore was calculated by taking the mean of the speed score, inclusivity score, and specificity score for each unique primer set-target pair. All pairs were ranked by score and the highest scored assays were selected as candidates for further evaluation.

### Lyophilized Assay Stability Testing

Lyophilized LAMP pellets were vacuum sealed in an aluminum pouch with a desiccant inserted. Pouches were stored in -20C, room temperature and a hybridization oven set to 33C. Pouches were rehydrated at designated timepoints and tested on the QuantStudio 6 for stability measurements.

### Modified Hudson Development

The original Hudson recipe was adapted for compatibility with LAMP and removal of heat lysis incorporating a final concentration of the following components in a LAMP reaction: 1mM EDTA, 20mM TCEP and 0.5% Triton-X-100.

### Primer Omission Test

Omission test was performed using a fast-performing primerset from LML-1 on T00 (consensus target). For each omission, one or multiple primers were left out of the 10x primerset mix. Tests were performed using the Thermofisher Superscript mastermix and the Bst-XT-WS dekitted formulation described above. LAMP reactions were performed on the qPCR as noted in the qPCR reactions section above.

### Systematic dataset of controlled inner-primer mismatches

10 primer sets from the LML-1 dataset were selected for systematic analysis of inner-primer mismatches. First, we filtered for high performing primersets (Tp < 30) and subsequently performed a principal component analysis (PCA) on thermodynamic properties including %GC, melting temperature and predicted binding stability. 10 primer sets were selected using farthest point sampling. For the 10 primer sets selected, we introduced 1,3,5,7 mismatches at a time on either the 5’ and 3’ end of the F1c, F2, B1c and B2 primer types yielding 330 unique primersets. Mismatch types were introduced at ratios reported above. Primersets were mixed in such a way that incorporates one mutated primer type per primerset. Reactions were performed on the BioMarkX device as noted in the BioMark reactions section above.

### RT-LAMP on LASV clinical samples

#### Clinical sample collection and Ethics statement

Plasma was collected from febrile patients at Alex Ekwueme Federal University Teaching Hospital (Abakaliki, Nigeria), Irrua Specialist Teaching Hospital (Irrua, Nigeria) and Federal Medical Centre Owo (Owo, Nigeria). All samples used in the study were clinical excess collected under Harvard IRB24-0563 Development and Deployment of Nucleic Acid-Based Molecular Detection Tools and National Health Research Ethics Committee of Nigeria protocol NHREC/01/01/2007 Sentinel, A Pandemic Preemption and Response System for Real -Time Detection of Viral Threat. All research activities complied with relevant ethical regulations and institutional policies and were approved by the appropriate institutional review boards.

#### RNA extraction, Altona qRT-PCR and aliquoting

RNA was extracted by KingFisher with 5x MagMAX Pathogen RNA/DNA (ThermoFisher) and eluted in 100 μL of elution buffer. After extraction, 10 μL of RNA was used for RealStar Lassa RT-PCR 2.0 kit (Altona Diagnostics, #642013). The RealStar assay was performed as per manufacturer instructions, except all volumes were reduced by half to conserve reagents. Briefly, 10μL of Mastermix GPC gene was mixed with 5μL of extracted RNA or internal control. This was repeated for the Mastermix L gene. Cycling was performed as follows: 1 cycle: 55°C for 20 mins; 1 cycle: 95°C for 2 mins; 45 cycles: 95°C for 15 sec, 55°C for 45 sec, 72°C for 15 sec. The remaining RNA volume was aliquoted into 96 well plates for LAMP assays and mNGS. RNA plates were stored for a minimum of 1 day and a maximum of 1 week at -80C until the assay was performed.

#### Broad LIV-Liberia

Plasma samples were provided by the National Reference Laboratory of Liberia and were collected from febrile patients at clinical sites across Liberia; information on site of collection and patient characteristics was not obtained for this study, only date of collection and result of initial Altona RealStar 2.0 LASV PCR were used. This work received IRB exemption from the University of Liberia IRB URL-IRB00013730. Extracted RNA samples were tested in triplicate using a singleplex primer set (Lib-S-PS18) with the SuperScript IV RT LAMP master mix and SYTO9 at 10 µL rxn volumes. Final concentrations were as follows: FIP/BIP: 1.6 uM, F3/B3: 0.2uM and FL/BL 0.4uM, 1x SSIV, 0.5uM SYTO9, 10% by V of extracted RNA. A serial dilution of control dsDNA and ssRNA targets was run alongside each plate of samples. Each run included at least one non-template control well to assess for non-specific amplification. Fluorescence was recorded in the FAM channel every minute for a period of 60 minutes.

#### Broad LII v1

Extracted RNA samples were tested in duplicate using a singleplex primer set (cII-NP-PS59) with the SuperScript IV RT LAMP master mix and SYTO9 at 10 µL rxn volumes. Final concentrations were as follows: FIP/BIP: 1.6 uM, F3/B3: 0.2uM and FL/BL 0.4uM, 1x ROX reference dye, 1x SSIV, 0.5uM SYTO9 and 10% by V of extracted RNA. A serial dilution of control dsDNA and ssRNA targets was run alongside each plate of samples. Each run included at least one non-template control well to assess for non-specific amplification. Fluorescence was recorded in the FAM channel every minute for a period of 60 minutes.

#### Broad LII v2

Extracted RNA samples were tested in triplicate using a duplex primer set (cII-NP-PS59d20/PS35805) using the SuperScript IV RT LAMP master mix and SYTO9 fluorescent dye at 20 µL rxn volume. Final concentrations were as follows: FIP/BIP: 1.6 uM, F3/B3: 0.2uM and FL/BL 0.4uM, 1x SSIV, 0.5uM SYTO9, 1x ROX reference dye and 28% by V of extracted RNA. Samples were run across three separate plates, consecutively, on the LightCycler 96. For the first plate, a standard dilution of synthetic target was run alongside samples in order to assess the limit of detection. For subsequent runs, a high copy (1e4 copies/uL) positive control synthetic RNA was included in each plate. A non-template control (NF-H2O) was included in each plate. Fluorescence was recorded in the FAM channel every minute for a period of 60 minutes.

#### Broad LII v3

Extracted RNA samples were tested in triplicate using a duplex primer set (cII-NP-PS26d20/PS0) using the lyophilized assay format containing all reaction components except for primers at 20 µL reaction volume. Lyophilized reaction mixes were prepared at the Broad Institute. (see lyophilization above)

In Nigeria, pellets were resuspended with primerset, water and extracted sample RNA at final concentrations: 1.6 uM, F3/B3: 0.2uM and FL/BL 0.4uM, 38.4% by volume of extracted sample RNA. Samples were run across three separate plates, consecutively, on the LightCycler 96. For the first plate, a standard dilution of synthetic target was run alongside samples in order to assess the limit of detection. For subsequent runs, a high copy (1e4 copies/uL) positive control synthetic RNA was included in each plate. A non-template control (NF-H2O) was included in each plate. Fluorescence was recorded in the FAM channel every minute for a period of 60 minutes.

#### LASV LAMP Clinical Sample Data Analysis

After performing re-extraction, some clinical positive samples tested negative in the repeat Altona qPCR. Due to inconclusive results, these samples were excluded from data analysis. A reaction is considered positive if a time to positive (Tp) is determined within the specificity window (determined by NTC amplification) after normalizing the fluorescence curve. A sample is considered positive or negative for LAMP if 2 out of 3 replicates showed concordance with either result. For clinical positives that were not detected with LAMP, Tp was imputed to 60 for visualization purposes.

### mNGS - LASV

Unbiased metagenomics was performed following the VirCapSeq-VERT protocol^36^. Briefly, extracted nucleic acid was quantified and cDNA was synthesized (First strand: SuperScript IV RT, second strand: exo-Klenow fragment NEB). Cleaned cDNA underwent enzymatic shearing and end repair, followed by ligation of Twist Universal Adapters (Twist Bioscience) and library amplification. Libraries were quantified and pooled evenly for hybridization capture with the VirCapSeq-VERT probe library. Enriched pools were sequenced on a NextSeq 2000 with 150bp paired end reads.

Reads were demultiplexed, deduplicated, and cleaned to remove human reads using viral-ngs. LASV genomes were assembled using the viral-ngs scaffold_and_refine_multitaxa workflow with several LASV references. LASV genomes were aligned with MAFFT in Geneious and maximum likelihood trees were generated with IQ-TREE (iqtree -s ./S_alignment_trim_ambg_stripped.fasta -st DNA -m GTR+G4+F -bb 1000 -alrt 1000). RT-LAMP primers were aligned to sample sequences using Geneious.

| **TaxID** | **Isolate name** | **L accession : S accession** |
|---|---|---|
| 3052310 | Lassa virus clade II ISTH2376-NIG-2012 | KM821997.1 : KM821998.1 |
| 3052310 | Lassa virus clade III Nig08-A19 | GU481073.1 : GU481072.1 |
| 3052310 | Lassa virus clade IV G502-SLE-2009 | KM821772.1 : KM821773.1 |
| 3052310 | Lassa virus Josiah | NC_004297.1 : NC_004296.1 |
| 3052310 | Lassa virus Pinneo-NIG-1969 | KM822127.1 : KM822128.1 |

### LAMP on MPXV Clinical Samples

#### Sample collection

Samples were collected from skin lesions of MPXV-suspected individuals and provided by collaborators at Kenema Government Hospital (KGH) in Kenema, Sierra Leone. Swab samples were stored in viral transport Media (VTM) or PBS in -20°C until ready for use. All research activities complied with relevant ethical regulations and institutional policies and were approved by the appropriate institutional review boards. Research activities at Kenema Government Hospital (KGH) were conducted under approval from the Sierra Leone Ethics and Scientific Review Committee (protocol 002/05/2024). Research activities at the Broad Institute were conducted under approvals from the Harvard Longwood Campus Institutional Review Board (protocols IRB24-0562, IRB24-0563). These studies utilized clinical excess specimens; the secondary use of these biological specimens was approved with a waiver of informed consent in accordance with the aforementioned protocols.

#### DNA extraction

Clinical samples were extracted with the QIAamp DNA Micro Kit (Qiagen, #56304) using the protocol for Isolation of Genomic DNA from tissues. Extractions were performed with 400μL of lesion sample input and eluted into 200μL of water. Extracted DNA was aliquoted for daily use and stored in -20C until ready for use.

#### Radi Fast MPXV qPCR assay

qPCR was performed using the RADI FAST MPXV Detection Kit (IVD) (KH Medical, #RV105) following manufacturer instructions. Briefly 15μL of MM-probe mix and 5μL of extracted DNA or positive control was added into each well. Real-time qPCR was performed on a Roche LightCycler480 (Roche) with the following cycling conditions: 95C for 20 s (1 cycle), 95C for 2s followed by 60C for 5 s (45 cycles). Data was analyzed using the LightCycler 480 II software version 1.5.1.62 SP3.

#### MPXV LAMP on extracted clinical samples

Pre-made MPXV LAMP pellets were rehydrated by adding 3.45μL of 10X MPXV primer mix (16uM FIP/BIP, 2uM F3/B3, 4uM FL/BL), 12μL of sample and 19μL of water for a total volume of 34.5uL. Reactions were vortexed briefly to resuspend and placed in the DxHub device pre-heated to 65°C. Fluorescence was recorded in the FAM channel (488nm) every 20 seconds for a period of 60 minutes. Three technical replicates were run for all 56 samples consecutively. 3 replicates of synthetic DNA controls and non template controls (NTCs) were included on all days of testing.

#### MPXV LAMP on unextracted clinical samples

8 LAMP and qPCR negative samples and 8 LAMP and qPCR positive samples with variable times to detection were selected for extraction-free testing. 5X Modified Hudson (5X MH) buffer was prepared as follows: 5mM EDTA, 100mM TCEP and 2.5% Triton-X-100. Pellets were rehydrated with 3.45μL of 10X MPXV LAMP primer mix and 24.05μL of water. In a BSL-3, clinical samples were mixed with 5X MH at a 1:5 (MH:sample) ratio and incubated at room temperature for 5 minutes. Then, 7μL of MH:sample mix was added to the rehydrated pellet and placed in the DxHub device pre-heated to 65°C. Fluorescence was recorded in the FAM channel (488nm) every 20 seconds for a period of 60 minutes. Two technical replicates were ran for positives and three technical replicates were run for negatives consecutively.

#### MPXV DxHub Data Analysis

Two samples were excluded from the data analysis due to duplicated extraction and inconclusive qPCR results (positive designated sample with Ct = 40). After baseline correction (all data points were subtracted from mean fluorescence 1 - 4 minutes), positivity was called if a given reaction passes the 1000 RFU cutoff at any point between 0 and 30 minutes for extracted samples and 0 and 25 minutes for extraction-free samples. The time cutoff was set based on NTC amplification in non template controls and/or observed (if any) amplification of known negative samples. Time to positive (Tp) was recorded as the timepoint at which the fluorescence curve crosses the 1000 RFU cutoff. Sample positivity or negativity was determined if 2 out of 3 or 2 out of 2 replicates showed concordance with either result.

### mNGS - MPXV

Libraries were prepared from extracted samples with the Illumina VSP kit and sequenced on an Illumina MiSeq. Reads were first demuxed and then assembled using the viral-ngs pipeline in Terra (demux_deplete, assemble_ref_based with reference NC_063383).^48^. Sequences were aligned with squirrel, with default clade II settings.^49^ LAMP primers were aligned to samples on Geneious and analyzed for mismatches

### Statistics

Statistical tests we performed with SciPy^50^, statsmodels^51^ and stats.annotations^52^. Details of statistical test are provided in respective figure legends. For modeling, confidence intervals and statistical significance were estimated via bootstrapping, detailed below.

### Model training and selection

We combined the three datasets described in this paper to train our models - LMLv1, LMLv2, and Systematic. To avoid data leakage due to random splits, we split the data by experimental block in LMLv1 and LMLv2 instead of by individual wells. This allowed us to hold out specific blocks from LMLv1 and LMLv2 for validation or testing where appropriate. The Systematic dataset was only used for training.

The model input and output were assay unit and time-to-positive, respectively. Assay units were defined as experimental outputs grouped by primer set, target sequence, target concentration, and Bst formulation chemistry (ie WS, SS, or Bst-XT). Non-amplifying replicates were set to a time-to-positive of 60 min, and replicate values were averaged within each assay unit to get the final target time-to-positivite for regression.

The eight LAMP oligos (F3, F2, F1c, FL, B3, B2, B1c, and BL), together with their aligned target sites, were concatenated with spacer tokens between oligos. At each sequence position, the primer and target were encoded with two concatenated one-hot representations - four channels for the primer base and four channels for the aligned target base. An additional channel marked spacer positions. Master-mix identity (Bst-SS, Bst-XT-WS, or Bst-2.0-WS; one-hot encoded) and log₁₀ target concentration were also added per position in the sequence encoding, giving an initial 13-channel representation.

We also included per-primer thermodynamic and mismatch features. These included mismatch count, GC fraction, melting temperature, and ViennaRNA ΔG. Features were z-scored using statistics from the training fold and then encoded as additional input dimensions in the input representation corresponding to each oligo. In the Lyra models in our final Fusion models, we also included channels for the number of mismatches in the terminal 3 nt, terminal 5 nt, and first 5 nt of each oligo, together with a 5′-to-3′ position-weighted mismatch sum.

#### Fusion Models

We compared a random-forest baseline, CatBoost, TabPFN v2, and a physics-informed Lyra model, together with prediction-level ensembles combining these approaches. The random forest used primer-specific thermodynamic and mismatch descriptors, whereas CatBoost and TabPFN additionally incorporated mismatch-position features and assay context. The Lyra model combined aligned primer–target sequences with primer-role embeddings and position-aligned physical features, using a bidirectional Lyra encoder whose pooled representation was concatenated with tabular descriptors for regression. Fixed-fusion models were constructed by taking the unweighted arithmetic mean of independently generated predictions in minutes: Lyra with CatBoost, Lyra with TabPFN, or all three models together. No additional trainable fusion layer was used. Internal performance was evaluated using out-of-fold predictions across 19 experimental blocks, with sequence-identity isolation between training and held-out data. Lyra training duration was selected using an inner validation block before refitting on the outer training partition. The three-model ensemble was used for subsequent analyses, with its final mean prediction clipped to 0–60 minutes. External pathogen datasets were reserved for transfer evaluation and were not used to fit the models or adjust ensemble weights. Confidence intervals were calculated using 2,000 bootstrap resamples clustered by primer set.

#### Simplified Lyra

Simplified Lyra was a standalone bidirectional S4D model (width 64, dropout 0.2), with input encoding as described above (13-channel baseline, plus channels for primer-specific mismatch-count, GC fraction, melting temperature, and ViennaRNA ΔG). The final model hidden state was mean pooled across the sequence dimension to generate a final embedding, which was followed by a linear layer with a regression head. Block 0 was used for inner-fold validation and block 9 as the outer holdout. The training objective was a differentiable Spearman rank loss (weight 1.0) combined with a Huber loss (weight 0.3). Models were trained with AdamW (learning rate 10⁻³) for up to 300 epochs, with early stopping after 15 epochs without improvement on the inner-fold validation objective. Five models were trained on different seeds and their predictions were ensembled.

Transformer-based models^42^ were trained similarly as above, simply via drop-in replacement of Lyra with a Transformer with a RoPE embedding.^53^

Uncertainty used a nonparametric primer-set cluster bootstrap: primer sets were resampled with replacement, all units from each drawn set were retained (a set drawn k times contributed its rows k times), and Spearman’s ρ was recomputed on that expanded sample. 95% intervals are the 2.5th–97.5th percentiles of the finite draws. Paired model contrasts used the same draws for both models.

### GLAMP testing

#### Primer sets

For each assay (MPXV, LASV LII-NP, LIV-GPC, LIV-NP and LIV.A/B and relapsing fever Borrelia flaB), GLAMP was run against a single input target or a multiple sequence alignment. For MPXV, primersets were ranked based on Bst-SS and Bst-XT-WS mastermix and 10000,1000 and 100 copies per reaction. For all LASV subassays, reactions were ranked based on Bst-SS and 1000000 copies per reaction. Minimum anchor separation was set to 5 and the top 20 ranked sets per assay were taken forward.

Comparator sets were designed with the NEB LAMP primer design tool and GLAPD against the same reference sequence (T01 consensus for LASV and MPXV; FlaB-001 for Borrelia). GLAPD was run in common mode (-common,--mis_C 2, - loop, -num 20) with the minimum spacing between sets reduced to 20bp. Loop primers absent from the design were filled in from the reference sequence. The empirical arm comprised the top 20 primer sets previously screened experimentally for each assay.

#### Predicted performance

Every empirically tested and comparator set was assessed using the Evaluate function of GLAMP against the full target panel, giving a predicted Tp for each primerset and target. Predicted activity score for the empirically screened sets came from the Simplified Lyra model.

GLAMP designs were compared with each other predicted group (empirically screened sets, NEB and GLAPD) by two-sided Mann-Whitney U test. Measured and predicted values for the same empirically screened sets were compared by two-sided Wilcoxon signed-rank test. P values within each family of tests were corrected with Benjamini-Hochberg.

## Data availability

All data supporting the findings of this study are available at https://doi.org/10.5281/zenodo.22901592

## Code availability

Customized code and intermediate code files to reproduce all analyses supporting this manuscript and source code for GLAMP design tool are available at https://github.com/zclevine/LAMP_ML_analysis. The GLAMP primer design tool is available on the web at https://GLAMP.sabeti.broadinstitute.org/

## Acknowledgements

We thank New England Biolabs for providing pre-release enzyme formulations and for helpful discussions. We are grateful to Ho-Jun Suk from DxLabs for providing helpful discussions regarding the DxHub device. We are also grateful to Lyra Labs for providing compute to our work. We thank Hayden Metsky and Jon Arizti-Sanz for guidance on experimental design, Bryan K. Hsu for advice on preparing the GLAMP web tool, Jongwon Lim for reviewing the manuscript and Elyse Stachler for suggesting the tool name. This work was made possible by the John D. and Catherine T. MacArthur Foundation, HHMI, Flu Lab, and a cohort of generous donors through TED’s Audacious Project, including the ELMA Foundation, MacKenzie Scott, the Skoll Foundation, and Open Philanthropy. Funding was also provided by the US Centers for Disease Control and Prevention Office of Advanced Molecular Detection contracts 75D30122C14365, 75D30122C15113, and 75D30123C17983, as well as Office of Readiness and Response contract 75D30124C20246; Department of Health and Human Services (HHS) grant NU50CK000629 (Pathogen Genomic Centers of Excellence); United States Agency for International Development (USAID) grant 7200AA20CA00032 (Strategies to Prevent Spillover (STOP Spillover), led by Tufts University); National Institutes of Health (NIH) / National Institute of Allergy and Infectious Diseases (NIAID) grant U19AI110818 (Genomic Centers for Infectious Diseases), and National Institute of General Medical Sciences award Number T32GM007753 and T32GM144273 (ZCL). The views expressed in this publication do not necessarily reflect the views of CDC, HHS, USAID, NIH, NIAID, NIGMS or the United States Government. NIH support was limited to the described work performed in the United States - no NIH funds supported work in Nigeria, Sierra Leone, and Liberia. S.C.B. was additionally supported by the National Research Foundation of Korea (NRF) grant funded by the Korea government (MSIT) RS-2024-00349493.

The authors acknowledge the use of artificial intelligence tools, including OpenAI (GPT-6, Third Street, San Francisco, CA 94158), Anthropic (Claude Opus 4.6, Fable 5, Howard Street, San Francisco, CA 94105) and xAI (Grok 4.3, Page Mill Road, Palo Alto CA, 94304) to improve the clarity, organization, and structure of the manuscript and to assist with writing and editing code. These tools were not used to independently generate or analyze data or draw scientific conclusions. All scientific content, analyses, and interpretations remain the responsibility of the authors.

## Disclaimer

The findings and conclusions in this report are those of the authors and do not necessarily represent the official position of the Centers for Disease Control and Prevention.

## Author Contribution

Z.C.L, T.A., S.M.S., P.C.S., D.S.G., and C.T.H. conceptualized the study. Z.C.L. led large-scale dataset design and analysis pipeline development, with input from T.A. and S.M.S. Z.C.L and T.A. led assay development. Z.C.L and T.A. led the field investigation. T.A. led mechanistic investigations of mutation effects with input from Z.C.L. Z.C.L., T.A., M.G., K.M., and N.G. generated pathogen-specific and large-scale datasets. S.M.S. and K.R. led development of the GLAMP model, with input from Z.C.L.,T.A., and S.C.B. K.P., B.A., Y.W., and M.R.M. supported feature selection for model training and contributed to the technical development of the pipeline. P.E., D.N., J.D.S., and J.S.G. coordinated clinical sample collection. N.G., I.B., O.O.O.-E., I.U.F., O.K.E., M.S., M.M.R., A.F., A.S., J.S.G., A.B., C.J., S.G., F.O.S., M.G., K.M., J.D.S., T.P.K., M.S.K., H.S., and S.C.B. assisted in clinical sample testing. T.B.-F. assisted in Mpox sequencing and analysis. D.J.P. assisted in LASV metagenomic sequencing analysis. J.H.A., J.D.G., D.N., P.E., H.K., E.R.-P., C.W., C.I., N.W., M.M.P., B.B., and K.V.L.T. provided project administration. Z.C.L. and T.A. wrote the manuscript, with contributions from P.C.S. with input from all authors. P.C.S., C.T.H., A.O., and D.S.G. supervised the work.

