## Extended Figures for "Rapid LAMP Assay Development for Diverse Viral Threats using Machine Learning-Guided Primer Design"

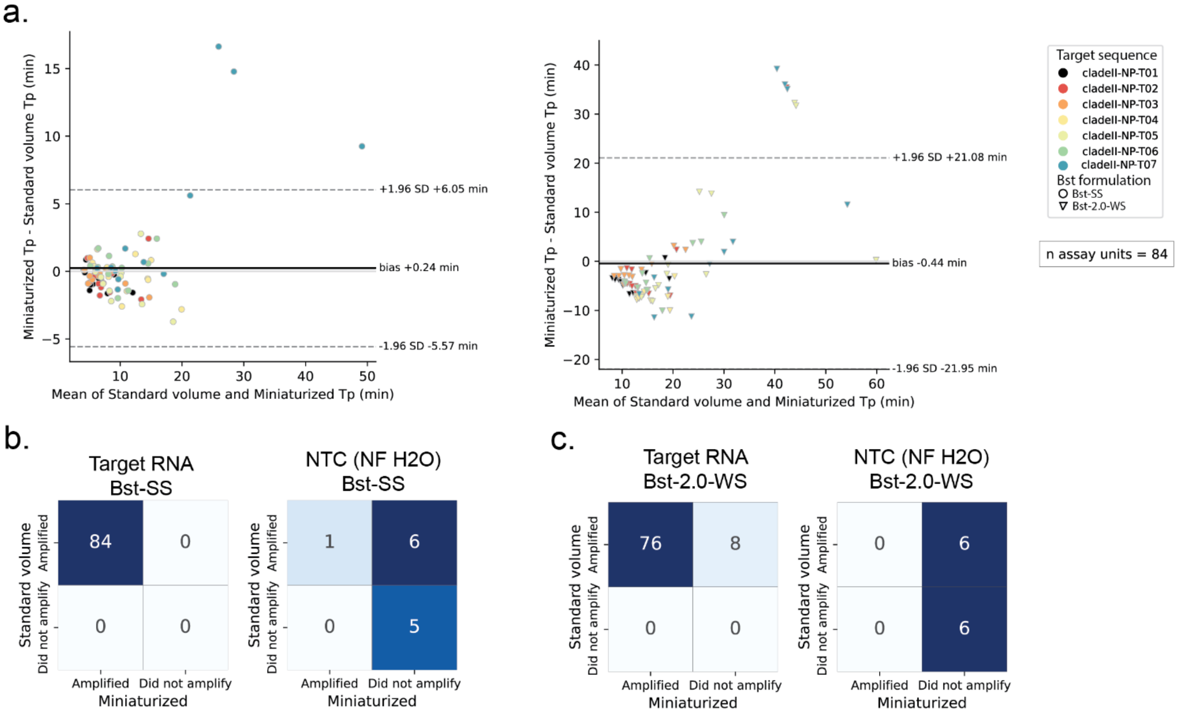


**Extended Figure 1 (a)** Bland-Altman plots comparing the Tp in minutes for the same LPS-target pairs in the standard volume (10uL, QuantStudio) and miniaturized volume (9nL, BioMarkX) for Bst-SS (left, circles) and Bst-2.0-WS (right, triangles). Bias is indicated by the solid line; 1.96 standard deviations from the bias line is shown in dashed lines. Colored by target sequences; the consensus sequence (0 LPS-target mismatches) is shown in black. **(b-c)** Agreement of amplification observed before 60 minutes for (b) Bst-SS and (c) Bst-WS for both target RNAs (1e6 copies/rxn) and non-template control (NTC, nuclease free water).

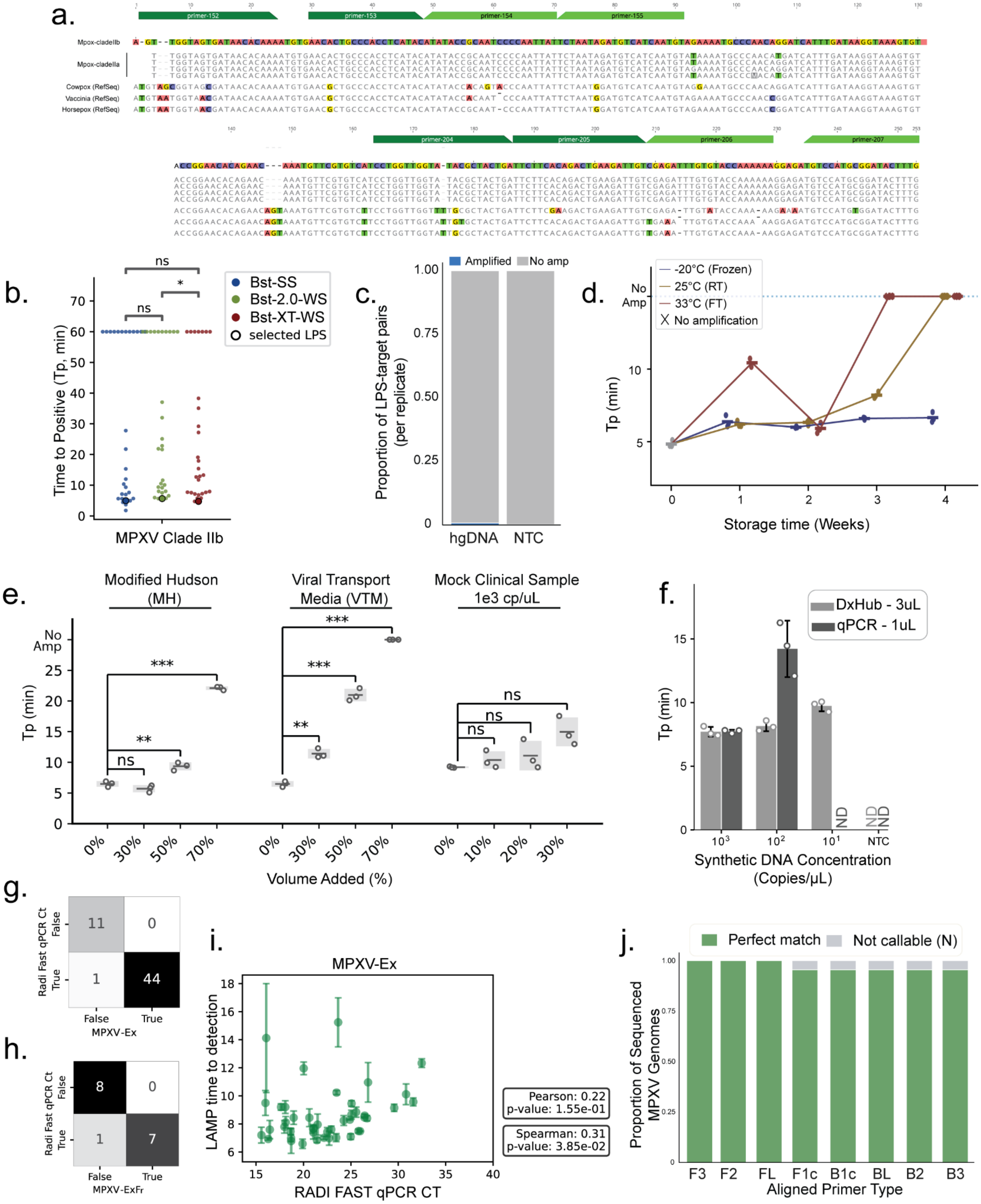


**Extended Figure 2 (a)** Alignment of all unique sequence variants in the target region for MPXV-cIIb shown from MPXV clade IIb (Sierra Leone, 2025 only) and MPXV clade IIa (Global, since 2015) from Pathoplexus. NCBI RefSeqs for Cowpox, Vaccinia, and Horsepox are shown to demonstrate the conservation of the target region in some poxviruses. **(b)** Time to Positive (Tp)

for each LPS-consensus target pair and Bst formulation; p-value indicates result of a Wilcoxon paired one-sided t-test comparing reaction speed for the same LPS across different Bst isoforms **(c)** MPXV target-primerset pairs (per replicate) with non-specific amplification in human genomic DNA or non-template control. **(d)** Long-term performance of the lyophilized MPXV LAMP Assay stored at three temperatures: Standard Storage ($-20^{o}C$), Room Temperature storage ($25^{o}C$), Field temperature storage ($33^{o}C$). LAMP assay was tested on synthetic MPXV DNA (104 copies/uL). Dotted line represents no amplification. **(e)** Lyophilized MPXV LAMP assay tolerance to Mpox sample storage media (VTM) and lysis buffer (MH) for extraction-free formats. Welch’s t-test, ns( not significant): $p \geq 5e-2$, * :$p < 5e-2$, ** : $p < 1e-2$, *** : $p < 1e-3$. Tp imputed to 30 if no amplification is observed. **(f)** LoD of lyophilized LAMP assay in two device formats: DxHub (34.5uL) and standard qPCR plate (10uL). Tp reported as “ND” if no amplification is observed within a 30 minute time window. **(g)** Contingency table for MPXV assay performance on extracted samples compared to reference qPCR (RADI FAST qPCR any samples with Ct < 40 considered a positive). **(h)** Contingency table for MPXV assay performance on unextracted samples compared to reference qPCR (RADI FAST qPCR) **(i)** MPXV time to detection across three replicates vs gold-standard qPCR time to detection for the same samples. **(j)** Alignment and mismatch assessment of MPXV selected primer to LAMP positive MPXV genomes.

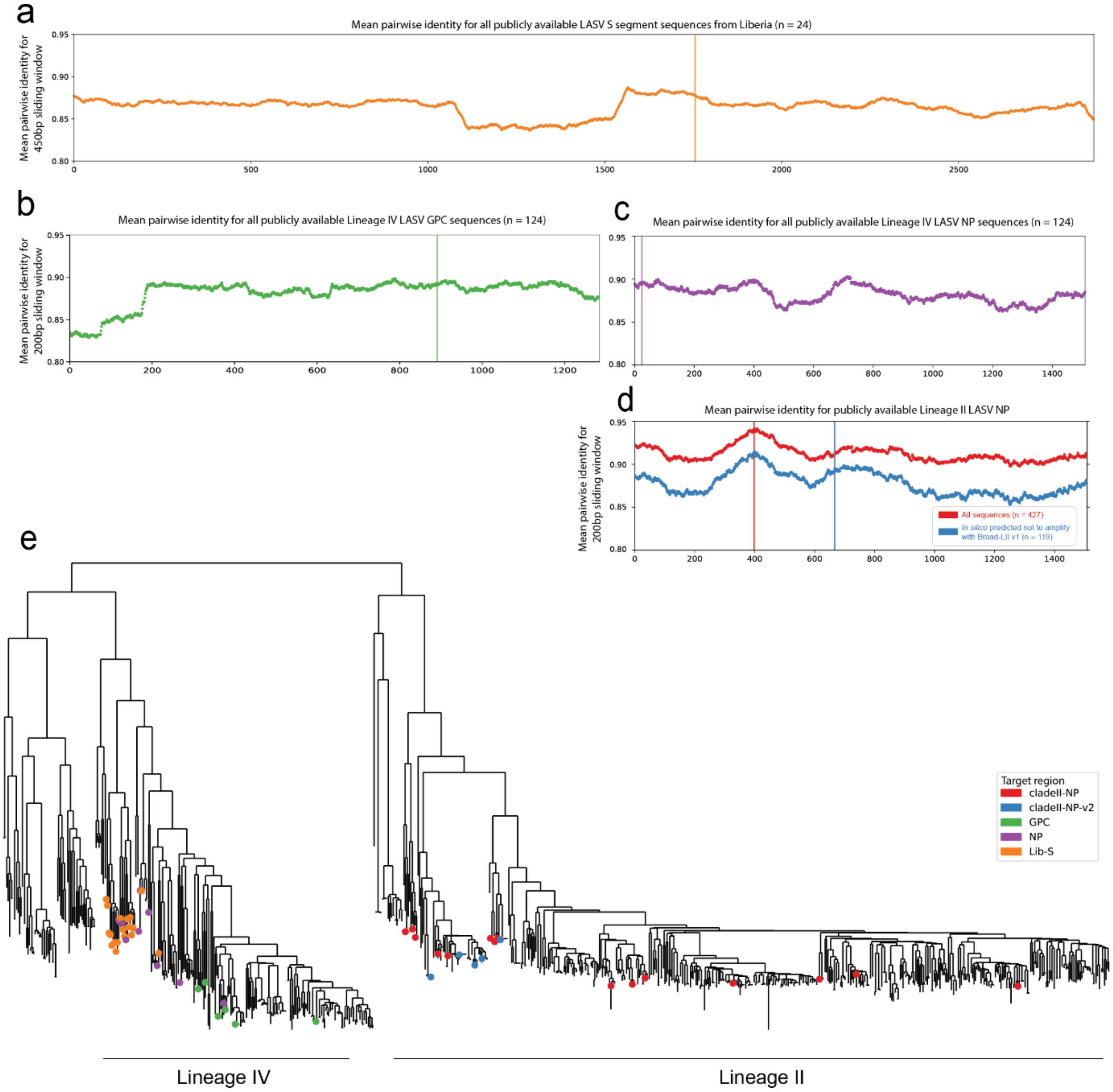


**Extended Figure 3 (a-d)** Mean pairwise identity for all sequences used to select the LASV target regions and generate a consensus sequence for primer design; selected target regions are shown by vertical lines for (a) LASV-LIV.A/B, (b) LASV-LIV-GPC, (c) LASV-LIV-NP and (d) LASV-LII-NP. **(e)** Phylogenetic tree for LASV S segment (NextStrain); genomes from which synthetic target IVT-RNAs were derived are highlighted with colored tips.

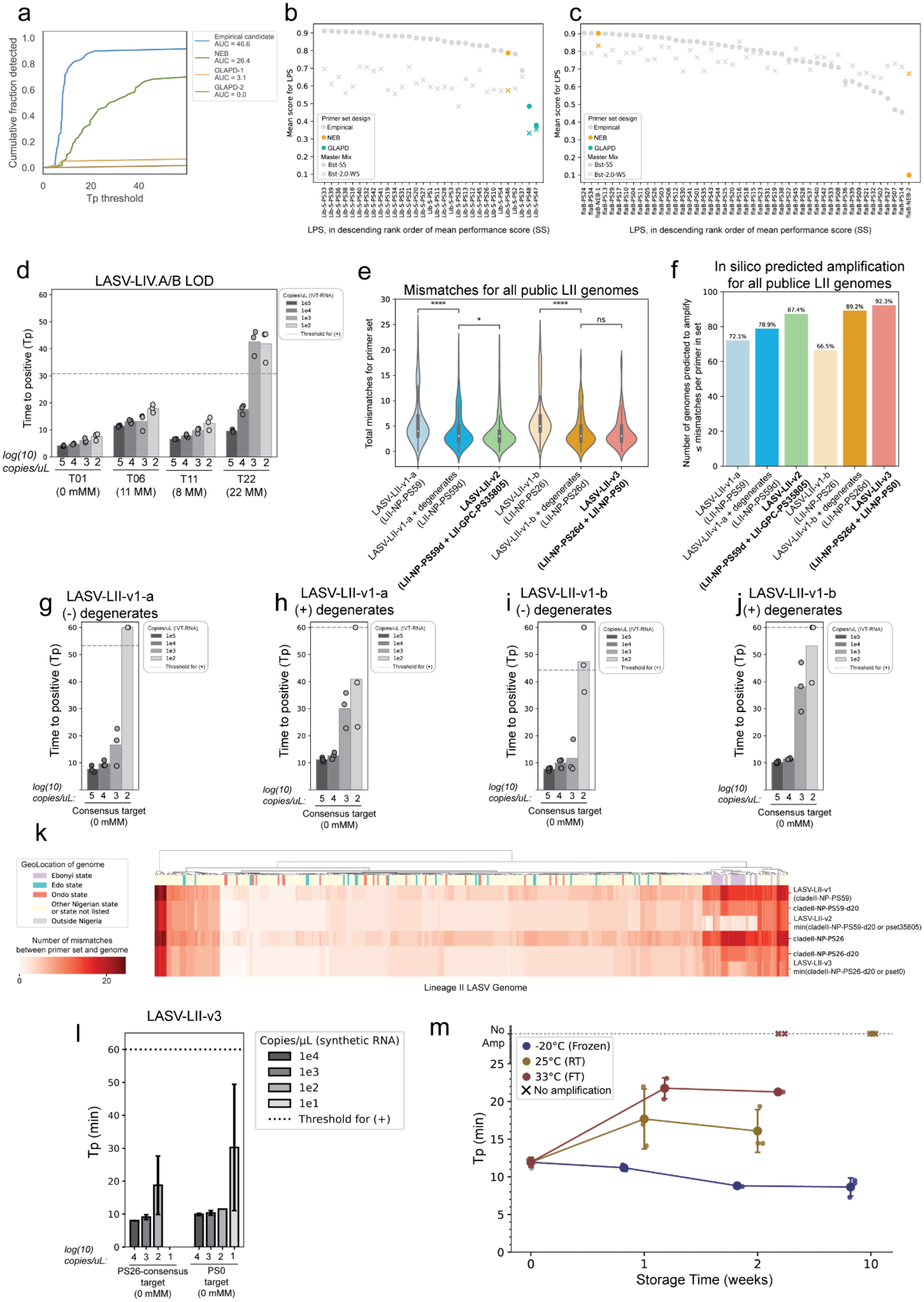


a
Cumulative fraction detected
1.0
0.8
0.6
0.4
0.2
0.0
0 20 40
Tp threshold
Empirical candidate AUC = 46.6
NEB AUC = 26.4
GLAPD-1 AUC = 3.1
GLAPD-2 AUC = 0.0
b
Mean score for LPS
0.9
0.8
0.7
0.6
0.5
0.4
0.3
0.2
0.1
Primer set design
Empirical
NEB
GLAPD
Master Mix
Bst-SS
Bst-2.0-WS
Lib-S-PS33
Lib-S-PS39
Lib-S-PS36
Lib-S-PS38
Lib-S-PS18
Lib-S-PS40
Lib-S-PS32
Lib-S-PS42
Lib-S-PS41
Lib-S-PS19
Lib-S-PS34
Lib-S-PS31
Lib-S-PS21
Lib-S-PS20
Lib-S-PS27
Lib-S-PS1
Lib-S-PS11
Lib-S-PS28
Lib-S-PS3
Lib-S-PS25
Lib-S-PS13
Lib-S-PS12
Lib-S-PS45
Lib-S-PS26
Lib-S-PS10
Lib-S-PS4
Lib-S-PS46
Lib-S-PS2
Lib-S-PS37
Lib-S-PS48
Lib-S-PS47
LPS, in descending rank order of mean performance score (SS)
c
Mean score for LPS
0.9
0.8
0.7
0.6
0.5
0.4
0.3
0.2
0.1
Primer set design
Empirical
NEB
GLAPD
Master Mix
Bst-SS
Bst-2.0-WS
flaB-PS24
flaB-PS34
flaB-NEB-1
flaB-PS13
flaB-PS29
flaB-PS17
flaB-PS10
flaB-PS04
flaB-PS11
flaB-PS05
flaB-PS26
flaB-PS03
flaB-PS06
flaB-PS12
flaB-PS30
flaB-PS41
flaB-PS01
flaB-PS35
flaB-PS43
flaB-PS44
flaB-PS25
flaB-PS20
flaB-PS16
flaB-PS18
flaB-PS15
flaB-PS23
flaB-PS31
flaB-PS19
flaB-PS38
flaB-PS22
flaB-PS45
flaB-PS28
flaB-PS37
flaB-PS40
flaB-PS42
flaB-PS33
flaB-PS08
flaB-PS36
flaB-PS39
flaB-PS09
flaB-PS21
flaB-PS32
flaB-PS02
flaB-PS27
flaB-PS07
flaB-PS14
flaB-NEB-2
LPS, in descending rank order of mean performance score (SS)
d
LASV-LIV.A/B LOD
Time to positive (Tp)
60
50
40
30
20
10
0
Copies/uL (IVT-RNA)
1e5
1e4
1e3
1e2
Threshold for (+)
log(10) copies/uL
5 4 3 2
T01 (0 mMM)
5 4 3 2
T06 (11 MM)
5 4 3 2
T11 (8 MM)
5 4 3 2
T22 (22 MM)
e
Mismatches for all public LII genomes
Total mismatches for primer set
30
25
20
15
10
5
0
****
*
****
ns
LASV-LII-v1-a (LII-NP-PS59)
LASV-LII-v1-a + degenerates (LII-NP-PS59d)
**LASV-LII-v2 (LII-NP-PS59d + LII-GPC-PS35805)**
LASV-LII-v1-b (LII-NP-PS26)
LASV-LII-v1-b + degenerates (LII-NP-PS26d)
**LASV-LII-v3 (LII-NP-PS26d + LII-NP-PS0)**
f
In silico predicted amplification for all publice LII genomes
Number of genomes predicted to amplify ≤ mismatches per primer in set
100
80
60
40
20
0
72.1%
78.9%
87.4%
66.5%
89.2%
92.3%
LASV-LII-v1-a (LII-NP-PS59)
LASV-LII-v1-a + degenerates (LII-NP-PS59d)
**LASV-LII-v2 (LII-NP-PS59d + LII-GPC-PS35805)**
LASV-LII-v1-b (LII-NP-PS26)
LASV-LII-v1-b + degenerates (LII-NP-PS26d)
**LASV-LII-v3 (LII-NP-PS26d + LII-NP-PS0)**
g
LASV-LII-v1-a (-) degenerates
Time to positive (Tp)
60
50
40
30
20
10
Copies/uL (IVT-RNA)
1e5
1e4
1e3
1e2
Threshold for (+)
log(10) copies/uL:
5 4 3 2
Consensus target (0 mMM)
h
LASV-LII-v1-a (+) degenerates
Time to positive (Tp)
60
50
40
30
20
10
Copies/uL (IVT-RNA)
1e5
1e4
1e3
1e2
Threshold for (+)
log(10) copies/uL:
5 4 3 2
Consensus target (0 mMM)
i
LASV-LII-v1-b (-) degenerates
Time to positive (Tp)
60
50
40
30
20
10
Copies/uL (IVT-RNA)
1e5
1e4
1e3
1e2
Threshold for (+)
log(10) copies/uL:
5 4 3 2
Consensus target (0 mMM)
j
LASV-LII-v1-b (+) degenerates
Time to positive (Tp)
60
50
40
30
20
10
Copies/uL (IVT-RNA)
1e5
1e4
1e3
1e2
Threshold for (+)
log(10) copies/uL:
5 4 3 2
Consensus target (0 mMM)
k
GeoLocation of genome
Ebonyi state
Edo state
Ondo state
Other Nigerian state or state not listed
Outside Nigeria
Number of mismatches between primer set and genome
0 20
LASV-LII-v1 (cladeII-NP-PS59)
cladeII-NP-PS59-d20
LASV-LII-v2 min(cladeII-NP-PS59-d20 or pset35805)
cladeII-NP-PS26
cladeII-NP-PS26-d20
LASV-LII-v3 min(cladeII-NP-PS26-d20 or pset0)
Lineage II LASV Genome
l
LASV-LII-v3
Tp (min)
60
50
40
30
20
10
0
Copies/μL (synthetic RNA)
1e4
1e3
1e2
1e1
Threshold for (+)
log(10) copies/uL:
4 3 2 1
PS26-consensus target (0 mMM)
4 3 2 1
PS0 target (0 mMM)
m
Tp (min)
No Amp
25
20
15
10
5
0
-20°C (Frozen)
25°C (RT)
33°C (FT)
No amplification
0 1 2 10
Storage Time (weeks)

**Extended Figure 4: (a)** Example of area under detection curve method for calculating inclusivity based on the proportion of target sequences detected (y-axis) at each observation time (x-axis), normalized by the total possible area under the curve (60). **(b)** Mean score (speed score, area under detection curve score, and specificity score) for all empirical LASV-LIV.A/B LPS, ordered by LPS performance with SS in decreasing order; comparison primer sets are shown for NEB LAMP Primer design tool (pink) and GLAPD (lightblue) **(c)** Mean score (speed score, area under detection curve score, and specificity score) for all empirical RF *Borrelia* flaB LPS, ordered by LPS performance with SS in decreasing order; comparison primer sets are shown for NEB LAMP Primer design tool (pink) **(d)** Performance of LASV-LIV.A/B on IVT-RNA with ten-fold serial dilutions ($10^5$- $10^2$ copies / uL); data is shown for the consensus target (T01: 0 mismatches between target sequence and primers) and diverse targets (T06:11 mismatches, T11: 8 mismatches, T22: 22 mismatches). The grey dashed line represents the cutoff for a positive test, calculated by the mean minus three standard deviations of the time to positive for all non-template controls. **(e)** Total number of mismatches between LPS and viral genome and **(f)** *in silico* prediction of percent of genomes that would amplify (heuristic: LPS will amplify genome if there are no more than two mismatches in any primer in the LPS) for all publicly available near-complete LASV-LII genomes for empirical candidate primer sets (LASV-LII-v1 & v2), degenerate primer sets, and degenerate + duplex primer sets (LASV-LII-v2 & v3). **(g,h)** Performance of LASV-LII-v1 on IVT-RNA with and without degenerate bases **(i,j)** Performance of LASV-LII-v2 with and without degenerate bases. Tp is imputed at 60 for reactions that did not amplify within the 60 minute observation period; circles indicate the individual technical replicate values and bar height represents the mean **(k)** Clustermap of mismatches between primer set and genome for all high-quality publicly available LASV LII genomes (NCBI Virus) **(l)**Limit of Detection of lyophilized LASV-LII-V3 assay on primary LPS target and secondary LPS target. The gray dashed line represents the cutoff for a positive test. **(m)** Long-term storage of the lyophilized LASV LAMP Assay at three temperatures: Standard Storage ($-20^oC$), Room Temperature storage ($25^oC$), Field temperature storage ($33^oC$). LAMP assay was tested on synthetic LASV RNA ($10^4$ copies/uL). The dotted line represents no amplification.

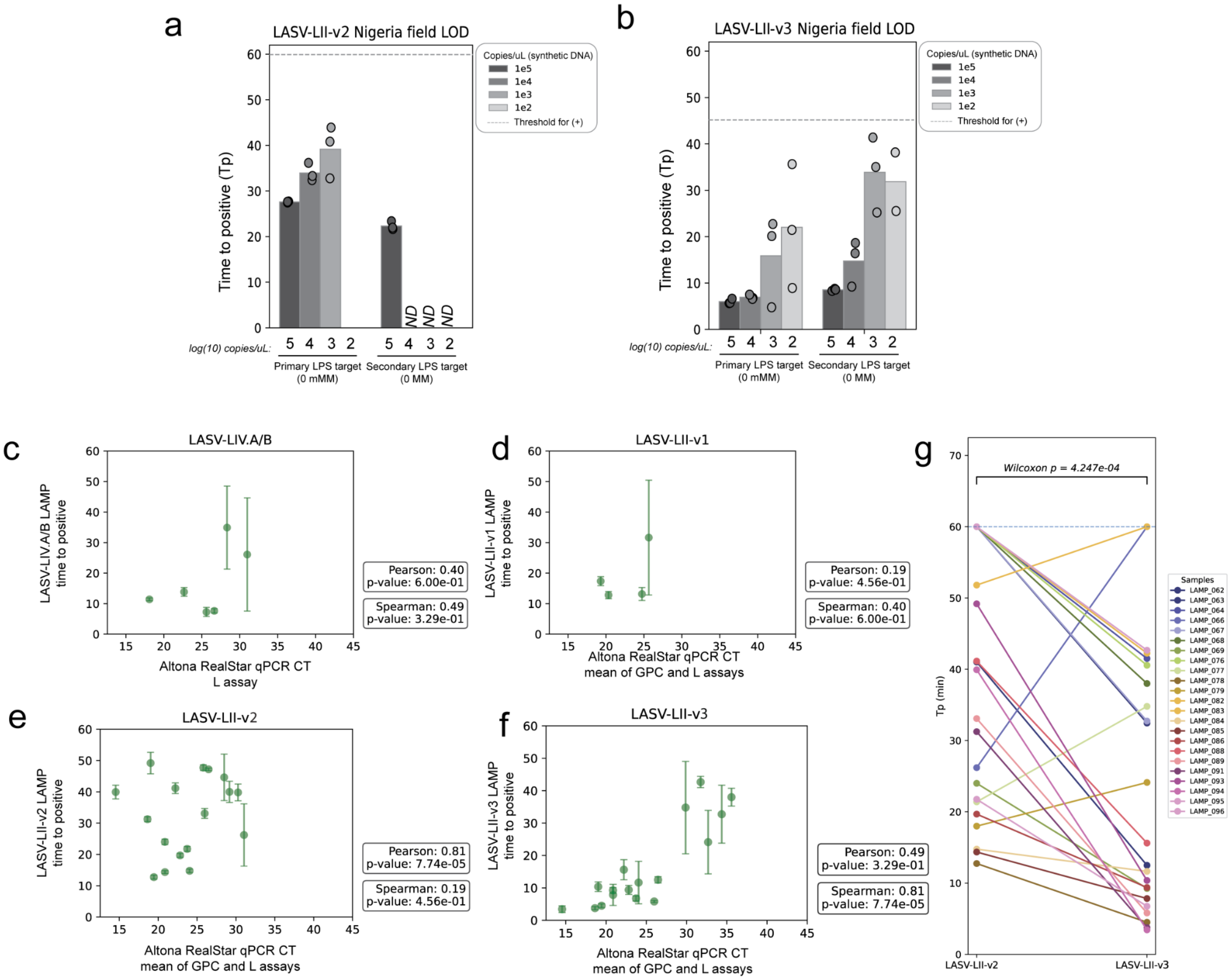



**Extended Figure 5 (a,b)** Performance of LASV assays with ten-fold serial dilutions ($10^5$- $10^2$ copies / uL) of IVT-RNA, performed on site during clinical testing in Nigeria after reagent transport. Data is shown for the consensus target (for each primer set in duplex assays), ND indicates no data available for that concentration. Tp is imputed at 60 for reactions that did not amplify within the 60 minute observation period; circles indicate the individual technical replicate values and bar height represents the mean. The grey dashed line represents the cutoff for a positive test, calculated by the mean minus three standard deviations of the time to positive for all non-template controls. **(c-f)** LASV LAMP time to positive versus qRT-PCR Ct (RealStar Altona 2.0) on the same extracted RNA. For the LASV-LIV.A/B assay (c) the reference is the Altona L segment Ct values, as there was a technical issue with the Altona GPC assay; for (d-f) the reference is the mean of the Altona L and GPC Ct values. **(g)** Paired comparison of time to positive for the same samples on LASV-LII-v2 and LASV-LII-v3; p-value indicate result of a Wilcoxon paired one-sided t-test evaluating whether the LASV-LII-v3 assay was faster than v2.

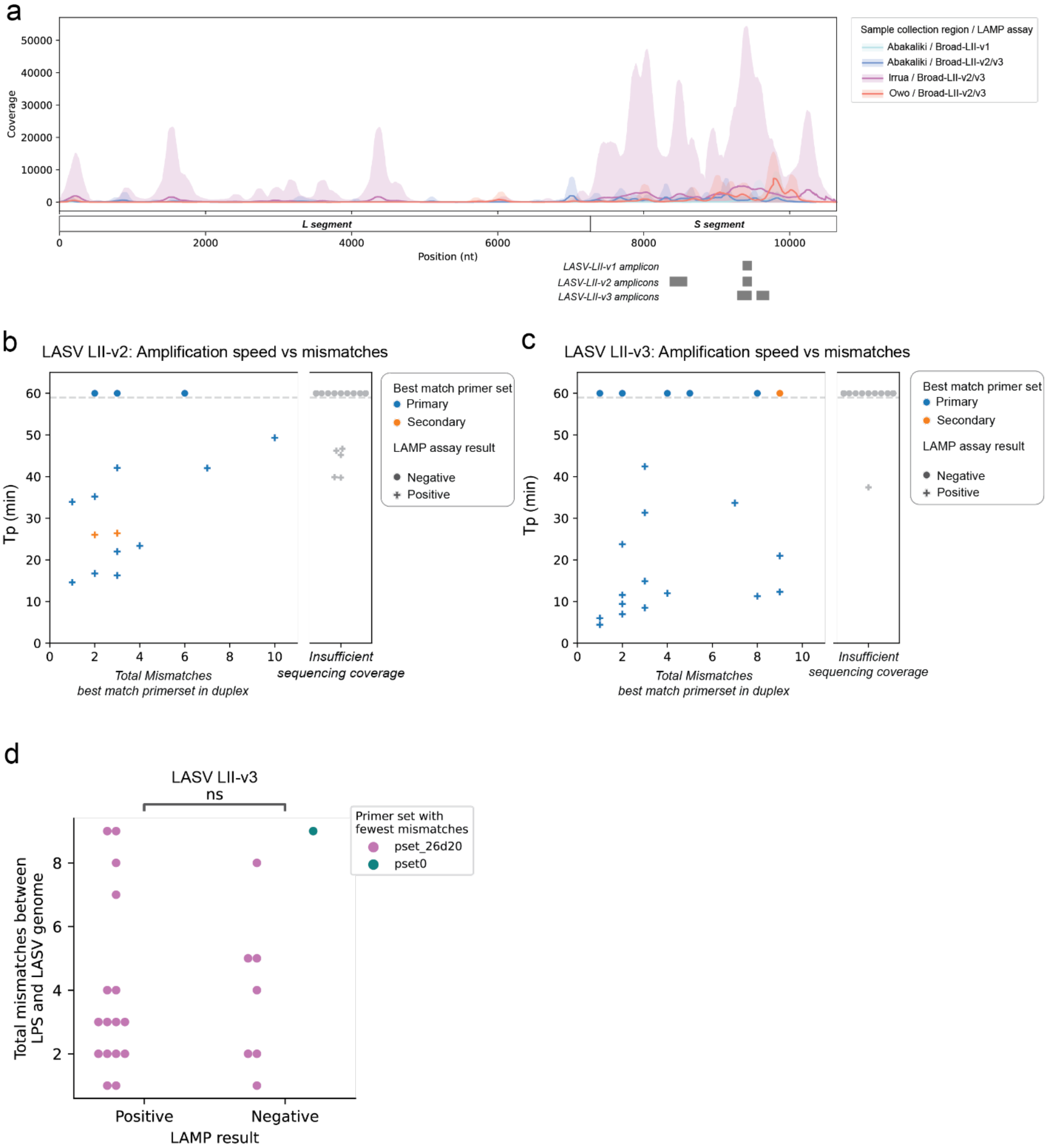


**Extended Figure 6: (a)** VirCapSeq-VERT sequencing coverage depth (solid line indicates the mean, shaded area indicates the range), colored by city of sample collection. LAMP assay amplification speed versus total mismatches between best-match primer set in the duplex assay and target genome for **(b)** LASV LII-v2 and **(c)** LASV-LII-v3. Mismatches were calculated only for samples with complete unambiguous coverage of all primer binding regions; time to positive values for samples with insufficient sequencing data are shown in grey. **(d)** Total mismatches between the best-match primer set in the duplex assay for (D) LASV-LII-v3 for RT-LAMP(+) vs RT-LAMP(-) samples; ns = t-test non significant.

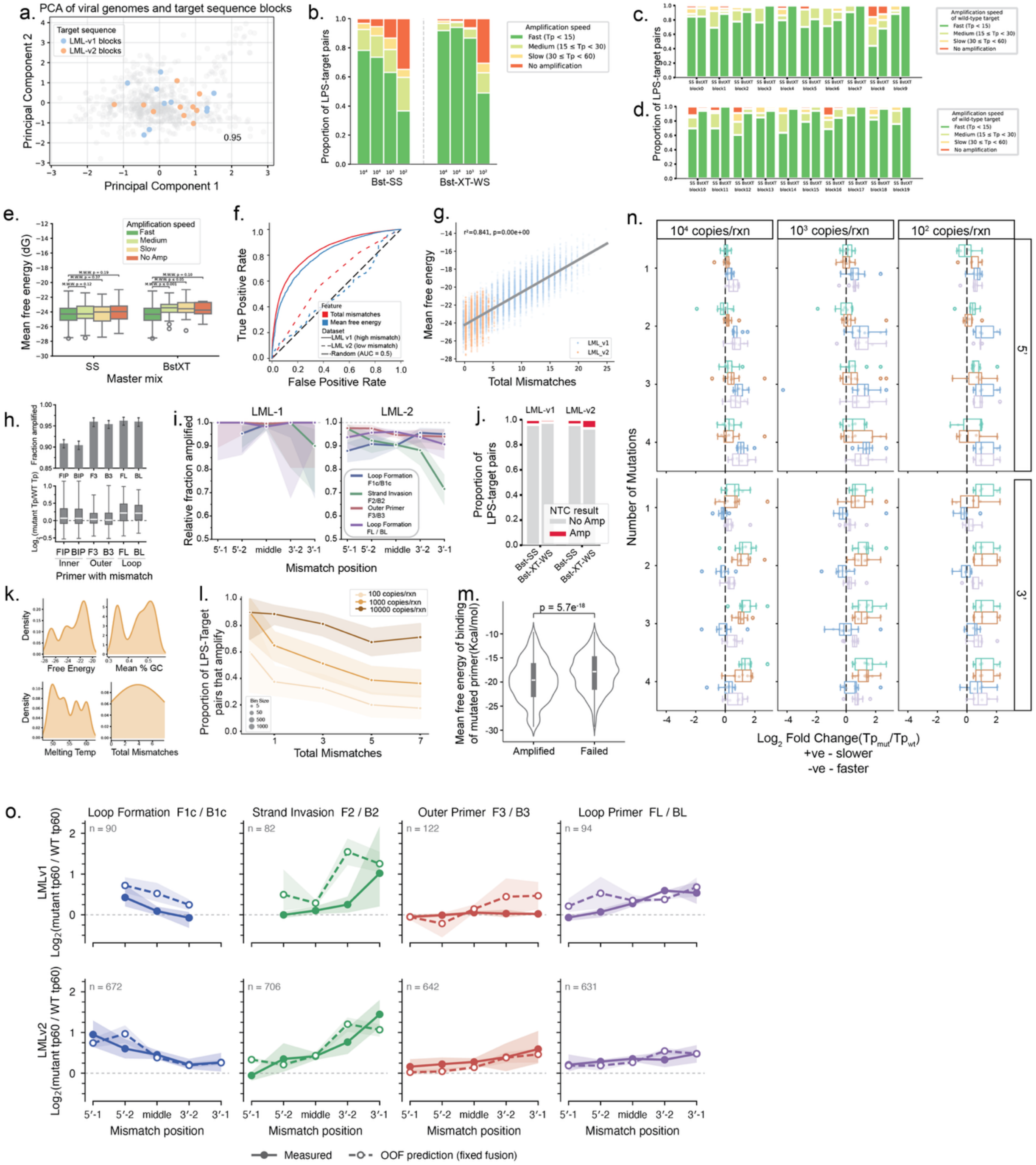


**Extended Figure 7: Mechanistic insights from Large LAMP datasets (a)** Principal component 1 (PC1, 36% of variance) and principal component 2 (PC2, 21% of variance) of dinucleotide counts for curated viral genomes (light grey). The coordinates of the dinucleotide composition for each target block in WT-1 (blue) and WT-2 (orange) are highlighted. **(b)** Proportion of LPS that amplified the wild type target sequence colored by amplification speed; amplification speed is defined by the mean Tp across replicates, separated into categories fast (<15 minutes), medium (15-30 minutes), and slow (>30 minutes). LPS that failed to amplify are shown in red; failed amplification is defined by ≤65% of replicates meeting the fluorescence threshold by the final timepoint, 60 minutes **(c-d)** Proportion of LPS that amplified the wild type target, separated by subsequence block and colored by amplification speed for WT-1 (c) and WT-2 (d). **(e)** Relationship between amplification speed (x-axis) and mean free energy of primer-target binding for all primers in the LPS (y-axis). P-values represent the result of a one-sided Mann-Whitney test evaluating the hypothesis that lower mean free energy is associated with faster amplification; ns: 5.00e-02 < p <= 1.00e+00, *: 1.00e-02 < p <= 5.00e-02, **: 1.00e-03 < p <= 1.00e-02, ***: 1.00e-04 < p <= 1.00e-03, ****: p <= 1.00e-04 **(f)** AUC-ROC curve plotting true positive rate versus false positive rate for predicting successful amplification at different cutoffs for total mismatches (red) and mean free energy (blue); successful amplification was defined as at least 65% of replicates reaching fluorescence threshold by the final timepoint, 60 minutes, regardless of mean Tp **(g)** Mean free energy of primer-target binding for all primers in LPS vs total mismatches, colored by dataset. Grey line represents a linear regression of the plotted values; Pearson correlation r2 and p-value are shown **(h)** (*left*) Fraction of reactions amplifying when mismatches were confined to a single primer(n = 13,196). Only reactions whose perfectly matched control amplified in every replicate are included. Error bars, 95% Wilson CI. (*right*) $\log_2$(mutant Tp / matched-control Tp) for the reactions that amplified (n = 12,276). Boxes, median and interquartile range; whiskers, 5th–95th percentiles. **(i)** Fraction of reactions amplifying when mismatches were confined to a single primer and n = 1 for LML-1 (left) and LML-2 (right). Forward and reverse primers are pooled by role. Positions are numbered from each terminus. Shading is 95% Wilson CI. **(j)** Proportion of LPS that amplified the non-template control (water only, no DNA target); amplification is defined by >65% of replicates meeting the fluorescence threshold by the final timepoint, 60 minutes **(k)** Distribution of primer–target properties across the systematic dataset, including GC content, melting temperature (Tm), total primer–target mismatches, and mean primer binding free energy. **(l)**Proportion of LPS–target pairs that successfully amplified as a function of total primer–target mismatches. Shaded ribbons show the 95% confidence intervals, n-bootstraps = 5,000 **(m)** $\Delta G$ for mutated primer in reactions that amplified versus failed in the systematic mismatch panel. Two-sided Mann–Whitney U test. **(n)** Fold change in speed of mismatched reactions compared to wildtype at $10^2$, $10^3$ and $10^4$ cp/rxn. **(o)** Effect of primer mismatch position on amplification speed on measured and fixed fusion model predicted data stratified by primer type and LAMP mastermix.

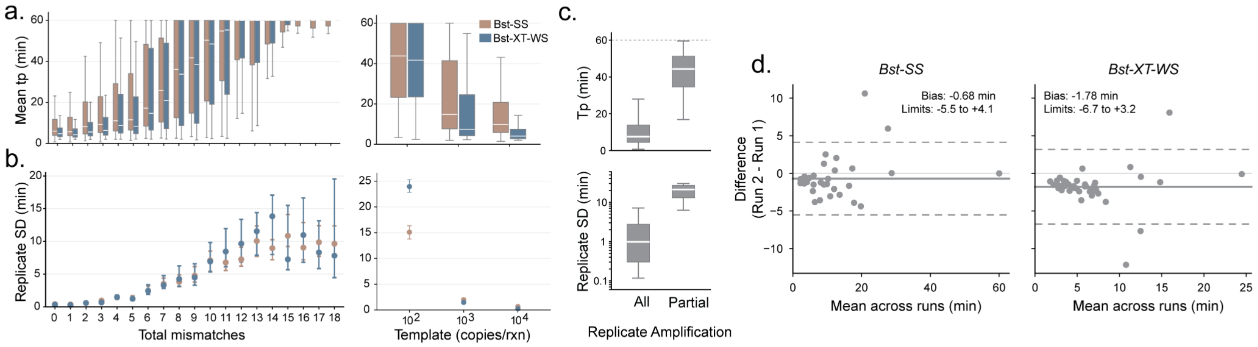


**Extended Figure 8: Replicability of LAMP time-to-positive measurements on the BioMark X. (a)** Mean Tp & **(b)** standard deviation (SD) between replicates as a function of (left) primer–template mismatch count (LML-1) and (right) template copy number (LML-2). Dashed lines mark Tp = 60. **(c)** Tp (top) and SD (bottom) between replicates for groups in which all replicate wells amplified (All) versus groups in which some but not all amplified (Partial). Boxes show median and interquartile range with whiskers at 1.5 × IQR; outliers are omitted. **(d)** Bland–Altman comparison of mean Tp for 44 LPS re-tested in an independent BioMark X run. Solid lines indicate mean difference (bias) and dashed lines the 95% limits of agreement.

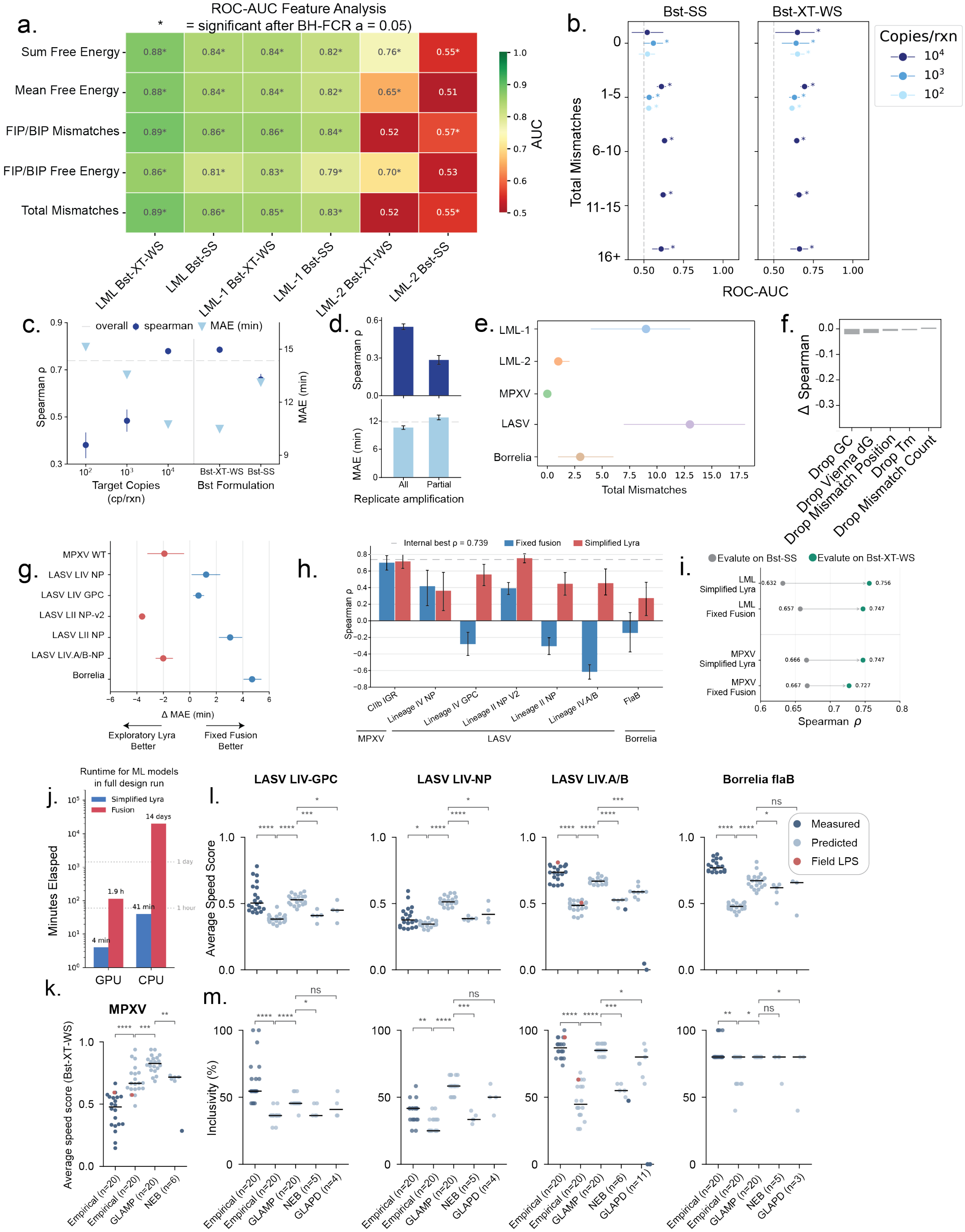


**Extended Figure 9: LAMP Machine Learning performance (a)** ROC-AUC values for binary amplification prediction based on mean free energy and mismatches at target concentration 1e4

copies/rxn binned by datasets **(b)** AUROC of mean free energy of primer-target binding for predicting successful amplification across mismatch counts and target concentrations for SS (left) and BstXT (right). **(c)** Best model (Lyra+TabPFN+CatBoost) Spearman coefficient and mean absolute error [minutes] binned by target concentrations and Bst formulation, compared to Spearman coefficient for dataset overall (dashed grey line). **(d)** Spearman correlation for reactions with all replicates amplified and some replicates amplified. **(e)** Distribution of total mismatches for all LPS-target pairs in each dataset; center point represents the median and horizontal line indicates the interquartile range [25%-75%] **(f)** Feature ablation experiments, quantified by change in Spearman coefficient compared to the best model (Lyra+TabPFN+CatBoost). **(g)** ΔMAE (Simplified Lyra − Fixed fusion) by assay; 95% paired bootstrap intervals. Negative favours Lyra; grey spans zero. Unadjusted. **(h)** Model transfer Spearman coefficient at zero mismatch count for pathogen-specific datasets for Mpox, Lassa virus, and relapsing fever Borrelia, compared to Spearman coefficient for best fixed-fusion model on original dataset (dashed grey line), for the fixed-fusion model (blue) and Simplified Lyra model (red) for improved generalizability. **(i)** Difference in Spearman p for models trained on Bst-SS when evaluated on Bst-SS or Bst-XT datasets.**(j)** Run time in minutes for designing LAMP primers (n targets = 10, length targets = 5kb, n LPS candidates evaluated = 482,900) for Simplified Lyra (blue) compared to Fixed Fusion (red) on CPU or GPU architecture. **(k-m)** Comparison of GLAMP designs with empirical and existing design tools. Average speed score across $10^2$, $10^3$ and $10^4$ copies/rxn for MPXV primer sets with Bst-XT-WS (k) and Average speed score (l) and inclusivity (m) of primer sets designed against LASV LIV-GPC, LASV LIV-NP, LASV LIV.A/B and Borrelia flaB at 1e6 copies/rxn with Bst-SS. Speed score is $1 - Tp/60$. Inclusivity is the percentage of target sequences predicted to amplify within 30 minutes. ns, not significant; $*p < 0.05$; $**p < 0.01$; $***p < 0.001$; $****p < 0.0001$
