## Extended Tables for "Rapid LAMP Assay Development for Diverse Viral Threats using Machine Learning-Guided Primer Design"

### Extended Table 1

| Target pathogen | MPXV | LASV | LASV | LASV |
| --- | --- | --- | --- | --- |
| Target lineage | cladeIIb | Lineage II | Lineage IV | Lineage IV.A |
| Target region name | MPXV-cIIb | LII-NP-R1, LII-NP-R2 | LIV-NP-R1, LIV-GPC-R1 | LIV.A-NP-R1 |
| Target region coordinates (reference genome) | 156548bp-15679bp (NC_063383) | LII-NP-R1: 1933-2255 (KM822128.1), LII-NP-R1: 2254-2490 (KM822128.1) | LIV-NP-R1: 1585-1884 (KM821773 .1), LIV-GPC-R1: 880-1179 (KM821773 .1) | 1762-2211 (KM821798.1) |
| Candidate empirical primer set | MPXV-IIb-v1 | LII-NP-v1-a, LII-NP-v2-b | LIV-GPC-v1 | LIV.A-NP-v1 |
| Tested on clinical samples? | Yes | LII-NP-v1,LII-NP-v2, LII-NP-v3 | No | Yes |
| Degenerate-duplex primer set | - | LII-NP-v2, LII-NP-v3 | - | - |

### Extended Table 2

| LAMP assay | qPCR CT threshold | Total number of clinical samples (with CT < threshold) | Number LAMP positive | Number LAMP negative | sensitivity | 95% CI lower | 95% CI upper |
|---|---|---|---|---|---|---|---|
| LASV-LII-v1 | 45 | 27 | 4 | 23 | 14.8 | 5.9 | 32.5 |
| LASV-LII-v1 | 40 | 27 | 4 | 23 | 14.8 | 5.9 | 32.5 |
| LASV-LII-v1 | 35 | 21 | 4 | 17 | 19 | 7.7 | 40 |
| LASV-LII-v1 | 30 | 15 | 4 | 11 | 26.7 | 10.9 | 52 |
| LASV-LII-v2 | 45 | 38 | 17 | 21 | 44.7 | 30.1 | 60.3 |
| LASV-LII-v2 | 40 | 37 | 17 | 20 | 45.9 | 31 | 61.6 |
| LASV-LII-v2 | 35 | 28 | 17 | 11 | 60.7 | 42.4 | 76.4 |
| LASV-LII-v2 | 30 | 18 | 15 | 3 | 83.3 | 60.8 | 94.2 |
| LASV-LII-v3 | 45 | 32 | 17 | 15 | 53.1 | 36.4 | 69.1 |
| LASV-LII-v3 | 40 | 31 | 17 | 14 | 54.8 | 37.8 | 70.8 |
| LASV-LII-v3 | 35 | 22 | 16 | 6 | 72.7 | 51.8 | 86.8 |
| LASV-LII-v3 | 30 | 14 | 13 | 1 | 92.9 | 68.5 | 98.7 |
| LASV-LIV.A/B | 45 | 18 | 6 | 12 | 33.3 | 16.3 | 56.3 |
| LASV-LIV.A/B | 40 | 18 | 6 | 12 | 33.3 | 16.3 | 56.3 |
| LASV-LIV.A/B | 35 | 18 | 6 | 12 | 33.3 | 16.3 | 56.3 |
| LASV-LIV.A/B | 30 | 12 | 5 | 7 | 41.7 | 19.3 | 68 |
| MPXV-cIIb-Ex | 40 | 45 | 44 | 1 | 97.8 | 88.4 | 99.6 |
| MPXV-cIIb-Ex | 35 | 44 | 44 | 0 | 100 | 92 | 100 |
| MPXV-cIIb-Ex | 30 | 41 | 41 | 0 | 100 | 91.4 | 100 |
| MPXV-cIIb-ExFr | 40 | 8 | 7 | 1 | 87.5 | 52.9 | 97.8 |
| MPXV-cIIb-ExFr | 35 | 8 | 7 | 1 | 87.5 | 52.9 | 97.8 |
| MPXV-cIIb-ExFr | 30 | 7 | 6 | 1 | 85.7 | 48.7 | 97.4 |

### Extended Table 3

| **LAMP_assay** | **Site of Enrollment** | **Near complete coverage (>70% unambiguous)** | **Partial coverage (0-70% unambiguous)** | **No assembly** | **Not sequenced** | ***Total*** |
|---|---|---|---|---|---|---|
| LASV-LII-v1 | Abakaliki | 5 | 4 | 5 | 2 | ***16*** |
| | Irrua | - | - | - | 11 | ***11*** |
| LASV-LII-v2 & LASV-LII-v3 | Abakaliki | 2 | 4 | 4 | - | ***10*** |
| | Irrua | 11 | 9 | 2 | - | ***22*** |
| | Owo | 2 | 4 | - | - | ***6*** |

### Extended Table 4

| | LML-1 | | | MPXV | LIV-NP | LIV-GPC | LII-NP | LII-NP-v2 | LIV.A/B-GPC | Borrelia |
|---|---|---|---|---|---|---|---|---|---|---|
| **Unique LPS** | 404 | 376 | 330 | 29 | 63 | 62 | 62 | 63 | 31 | 45 |
| **Unique WT targets** | 1 | 1 | 1 | 1 | 1 | 1 | 1 | 1 | 1 | 1 |
| **Unique Mutant Targets** | 21 | 6 | 0 | 0 | 12 | 11 | 17 | 5 | 20 | 4 |
| **Number of Bst Formulations** | 2 | 2 | 1 | 3 | 1 | | | | | 2 |
| **Name of Bst Formulations** | Bst-SS, Bst-XT-WS | Bst-SS, Bst-XT-WS | Bst-SS | Bst-SS, Bst-XT-WS, Bst-2.0-WS | Bst-SS | Bst-SS, Bst-2.0-WS | Bst-SS, Bst-2.0-WS | Bst-SS | Bst-SS, Bst-2.0-WS | Bst-SS, Bst-2.0-WS |
| **Target concentrations (copies/rxn)** | 1e4 | 1e2, 1e3, 1e4 | 1e2, 1e3, 1e4 | 1e2, 1e3, 1e4 | 1e6 | 1e6 | 1e6 | 1e2, 1e4, 1e6 | 1e6 | 1e6 |
| **Average number of replicates** | 4.0 | 3.0 | 3.0 | 6.0 | 4.6 | 3.7 | 3.0 | 3.0 | 3.0 | 6.0 |
| **Total Unique Reactions Tested** | 17,776 | 15,792 | 990 | 87 | 819 | 1,488 | 2,232 | 1,134 | 1,302 | 450 |
| **Total Reactions Tested** | 71,984 | 48,384 | 1,710 | 2,088 | 3,780 | 5,766 | 6,678 | 3,402 | 3,906 | 2,700 |

### Extended Table 5

| | | Feature | AUC | Pvalue | Pvalue with Benjamini-Hochberg correction |
|---|---|---|---|---|---|
| LML 1 | SS | total_mismatches | 0.83 | 0.00E+00 | 0.00E+00 |
| | | FIP_BIP_mismatches | 0.84 | 0.00E+00 | 0.00E+00 |
| | | mean_free_energy | 0.8 | 0.00E+00 | 0.00E+00 |
| | | FIP_BIP_free_energy | 0.76 | 0.00E+00 | 0.00E+00 |
| | | mean_end_stability | 0.83 | 0.00E+00 | 0.00E+00 |
| | | FIP_BIP_end_stability | 0.81 | 0.00E+00 | 0.00E+00 |
| | BstXT | total_mismatches | 0.85 | 0.00E+00 | 0.00E+00 |
| | | FIP_BIP_mismatches | 0.86 | 0.00E+00 | 0.00E+00 |
| | | mean_free_energy | 0.83 | 0.00E+00 | 0.00E+00 |
| | | FIP_BIP_free_energy | 0.81 | 0.00E+00 | 0.00E+00 |
| | | mean_end_stability | 0.86 | 0.00E+00 | 0.00E+00 |
| | | FIP_BIP_end_stability | 0.86 | 0.00E+00 | 0.00E+00 |
| LML 2 | SS | total_mismatches | 0.61 | 4.40E-08 | 5.20E-08 |
| | | FIP_BIP_mismatches | 0.62 | 1.80E-09 | 2.30E-09 |
| | | mean_free_energy | 0.51 | 4.20E-01 | 4.30E-01 |
| | | FIP_BIP_free_energy | 0.52 | 1.40E-01 | 1.50E-01 |
| | | mean_end_stability | 0.49 | 6.50E-01 | 6.50E-01 |
| | | FIP_BIP_end_stability | 0.52 | 2.30E-01 | 2.40E-01 |
| | BstXT | total_mismatches | 0.65 | 1.90E-06 | 2.10E-06 |
| | | FIP_BIP_mismatches | 0.66 | 4.50E-07 | 5.20E-07 |
| | | mean_free_energy | 0.69 | 3.20E-08 | 4.00E-08 |
| | | FIP_BIP_free_energy | 0.73 | 2.30E-11 | 3.20E-11 |
| | | mean_end_stability | 0.71 | 1.20E-09 | 1.60E-09 |
| | | FIP_BIP_end_stability | 0.76 | 2.10E-14 | 3.00E-14 |
| LML all | SS | total_mismatches | 0.86 | 0.00E+00 | 0.00E+00 |
| | | FIP_BIP_mismatches | 0.86 | 0.00E+00 | 0.00E+00 |
| | | mean_free_energy | 0.83 | 0.00E+00 | 0.00E+00 |
| | | FIP_BIP_free_energy | 0.78 | 0.00E+00 | 0.00E+00 |
| | | mean_end_stability | 0.85 | 0.00E+00 | 0.00E+00 |
| | | FIP_BIP_end_stability | 0.82 | 0.00E+00 | 0.00E+00 |
| | BstXT | total_mismatches | 0.89 | 0.00E+00 | 0.00E+00 |
| | | FIP_BIP_mismatches | 0.89 | 0.00E+00 | 0.00E+00 |
| | | mean_free_energy | 0.86 | 0.00E+00 | 0.00E+00 |
| | | FIP_BIP_free_energy | 0.84 | 0.00E+00 | 0.00E+00 |
| | | mean_end_stability | 0.89 | 0.00E+00 | 0.00E+00 |
| | | FIP_BIP_end_stability | 0.89 | 0.00E+00 | 0.00E+00 |

### Extended Table 6

| | | | | |
|---|---|---|---|---|
| LII-NP-v2 | cladeII_NP_PS59d20 | F3 | cladeII_NP_43 | ATCCCATGAGAATATTTGGC |
| | | FIP | cladeII_NP_44_d20 | TACCAACCTATGTCRGGCTGTTAYTGYTTGAACTGTTTYAARTCTGTT |
| | | FL | cladeII_NP_45 | ATACACTTCTTCAGAGAACC |
| | | B3 | cladeII_NP_46 | CAGTTGATGACACTTAAAGA |
| | | BIP | cladeII_NP_47_d20 | TCCACAGGGTCTTCTGGACGACCTATGATGCARCTTGACCCAAGTGCC |
| | | BL | cladeII_NP_48 | TCAATGTCTATCCAGGTTTT |
| | PS35805 | F3 | cladeII_N-GPC_37_F3 | AAAGCAGTAAATGCACTAAT |
| | | FIP | cladeII_N-GPC_194_F1c/cladeII_N-GPC_194_F2 | CCAACACTTTGGCAATGATGTCTTGCAATTACAGCAAGTACTGGTATC |
| | | FL | cladeII_N-GPC_195_FL | CCCTGTCACAGTGTGGTTTA |
| | | B3 | cladeII_N-GPC_184_B3 | TACTCCTTTTGCAACAGTTC |
| | | BIP | cladeII_N-GPC_197_B1c/cladeII_N-GPC_197_B2 | ATGGTTCTTACCTAAATGAGACACTGTTATCATGTTATCTGCTTGCTG |
| | | BL | cladeII_N-GPC_198_BL | ATTTCTCCGATGATATTGAA |
| LII-NP-v3 | cladeII_NP_PS26d20 | F3 | cladeII_NP_19_d20 | CYACATCAATCCCATGAGAA |
| | | FIP | cladeII_NP_20_d20 | TATGTCRGGCTGTTAYATACACTTTGGCATCYTGYTTGAACTGTTTYA |
| | | FL | cladeII_NP_21_d20 | CTTCAGAGAACCAACAGAYT |
| | | B3 | cladeII_NP_34 | TGATGACACTTAAAGACTCA |
| | | BIP | cladeII_NP_35_d20 | TATYTCCACAGGGTCTTCTGGACGTGCARCTTGACCCAAGTGCCAAAA |
| | | BL | cladeII_NP_36 | ACCTTCAATGTCTATCCAGG |
| | PS0 | F3 | cladeII_NP-v2_1 | CCCACTTTCTGTGGTTTCCC |
| | | FIP | cladeII_NP-v2_2 | CCCTACATAGCTTCAAGAACCTCTGACTCAAGATCCACAGTGGTATTC |
| | | FL | cladeII_NP-v2_3 | ATTGTGGGTAGAGCTTGGGA |
| | | B3 | cladeII_NP-v2_4 | AAGGTGAAAAGATCCCTGGG |
| | | BIP | cladeII_NP-v2_5 | CCAGAGAGACAGATTTTGTAAAGTTTTGTTTCAGACACACCTGGTGAA |
| | | BL | cladeII_NP-v2_6 | ATGTTCTCATAAGGGTTCCT |
| LIV.A-NP-v1 | Lib-S-PS18 | F3 | Lib-S_13 | GCCTTGTGAATCAAGGAGTT |
| | | FIP | Lib-S_14 | TGACTAGTGCTGTTATAGATGCACTATGTCTTCAGAACCCTGACAGGT |
| | | FL | Lib-S_15 | TCCCTCGAAATATGGTCATC |
| | | B3 | Lib-S_16 | TTCACTTCTTCCGTGAGCCC |
| | | BIP | Lib-S_17 | TGCAGCAAATAGGTCTGTGACATCACCTGAAGCAATTTAAACAAGATT |
| | | BL | Lib-S_18 | AATCCCATGTGAATACTTAG |
| Mpox-IIb-v1 | Mpox-PS39 | F3 | mpxv_F3 | AGTTGGTAGTGATAACACAAA |
| | | FL | mpxv_FL | ATAATTGGGGATTGCGGTATAT |
| | | FIP | mpxv_FIP | ACATTGATGACATCTATTAGAAACACTGCCCACCTCATAC |
| | | B3 | mpxv_B3 | CAAAGTATCCGCATGGACA |
| | | BL | mpxv_BL | TTCTTCACAGACTGAAGATTGT |
| | | BIP | mpxv_BIP | CCTGGTTGGTATACGCTACTGATTTTTTGGTACACAAATCTCG |

### Extended Table 7

| Target Name | Accession Number | Sequence |
| --- | --- | --- |
| cII-NP-v2-T01 | Consensus | TAATACGACTCACTATAGCCCACTTTCTGTGGTTTCCCATCTGACTCAAGATCCACAGTGGTATTCTCCCAAGCTCTACCCACAATAGAGGTTCTTGAAGCTATGTAGGGCCAGCCGTCACCAGAGAGACAGATTTTGTAAAGTATGTTCTCATAAGGGTTCCTTTCACCAGGTGTGTCTGAAACAAACATTCCCAGGGATCTTTTCACCTTTAAAATAGACTTCAAGATGCCA |
| cII-NP-v2-T02 | MK107902.1 | TAATACGACTCACTATAGCCCACTTTCTGTGGTTTCCCATCTGACTCAAGATCCACAGTGGTGTTCTCCCAAGCTCTACCCACAATAGAGGTTCTTGAAGCTATGTAGGGCCAGCCGTCCCCAGAGAGACAAATTTTGTAAAGTATGTTTTCATAAGGGTTTCTTTCACCAGGTGTGTCTGAAACAAACATTCCCAGGGACCTTTTCACCTTTAGAATAGACTTCAGAATGCCA |
| cII-NP-v2-T03 | MK107958.1 | TAATACGACTCACTATAGCCCACTTTTTGTGGTTTTCCATCTGACTCTAGATCCACAGTAGTGTTCTCCCAAGCCCTGCCCACAATAGAGGTTCTTGAGGCTATGTAGGGCCAGCCATCACCAGAAAGACAGATCTTATAAAGTATGTTCTCATAAGGGTTCCTCTCACCAGGTGTATCTGAGACAAACATTCCCAGGGATCTTTTCACCTTTAAAATAGACTTCAAGATGCCA |
| cII-NP-v2-T04 | MK117996.1 | TAATACGACTCACTATAGCCCACTTTCTGTGGTTTCCCATCTGACTCAAGGTCTACAGTGGTATTCTCCCAAGCTCTACCCACAATGGAGGTTCTTGAAGCTATGTAGGGCCAGCCGTCCCCAGAGAGACAAATTTTGTAAAGTATGTTTTCATAGGGGTTTCTTTCACCAGGTGTGTCTGAAACAAACATTCCCAGGGACCTTTTCACCTTTAGAATGGACTTCAGAATGCCA |
| cII-NP-v2-T05 | MK118018.1 | TAATACGACTCACTATAGCTCACTTTCTGTGGTTTCCCATCTGACTCAAGGTCTACAGTGGTATTCTCCCAAGCTCTACCCACAATGGAGGTTCTTGAAGCTATGTAGGGCCAGCCGTCCCCAGAGAGACAAATTTTGTAAAGTATGTTTTCATAGGGGTTTCTTTCACCAGGTGTGTCTGAAACAAACATTCCCAAGGACCTTTTCACCTTTAGAATGGACTTCAGAATGCCA |
| cII-NP-v2-T06 | MK117853.1 | TAATACGACTCACTATAGCCCACTTTCTGTGGTTTCCCATTTGACTCCAGGTCCACAGTGGTATTCTCCCAAGCTCTACCCACAATGGAGGTTCTTGAGGCTATGTAGGGCCATCCGTCTCCAGAGAGGCAAATTTTGTAAAGTATGTTCTCATAAGGATTTCTTTCACCAGGTGTGTCTGAGACAAACATTCCCAGGGACCTTTTCACCTTCAGAATGGACTTCAAAATGCCG |
| cladeII-NP-T01 | Consensus | TAATACGACTCACTATAGAGGGAGGGCTTCAATGACTGCACTGGTCAAACCAGGTTGAGCAGGGAAAAGATCTGCCACATCAATCCCATGAGAATATTTGGCATCTTGCTTGAACTGTTTTAAGTCTGTTGGTTCTCTGAAGAAGTGTATGTAACAGCCCGACATAGGTTGGTAAAGAGCTATTTCCACAGGGTCTTCTGGACGACCTTCAATGTCTATCCAGGTTTTGGCACTTGGGTCAAGCTGCATCATTGAGTCTTTAAGTGTCATCAACTGAGAATAGGTCAGCCCTGTTGGAAACCCTGCTGACTGTAAAGA |
| cladeII-NP-T02 | MK107907.1 | TAATACGACTCACTATAGAGGGAGGGCTTCAATAACTGCACTGGTTAAACCAGGTTGAGCAGGGAAAAGATCTGCCACATCAATCCCATGAGAATATTTGGCATCTTGCTTGAACTGTTTTAAATCTGTTGGTTCTCTGAAGAAGTGTATGTAACAGCCCGACATAGGTTGGTAAAGAGCTATTTCCACAGGGTCTTCTGGACGACCTTCAATGTCTATCCAGGTTTTGGCACTTGGGTCAAGCTGCATCATTGAGTCTTTAAGTGTCATCAACTGAGAATAGGTCAGCCCTGTTGGAAACCCCGCTGATTGTAGAGA |
| cladeII-NP-T03 | MH887847.1 | TAATACGACTCACTATAGAGGGAGGGCTTCGATGACTGCACTGGTCAAACCAGGTTGAGCAGGGAAAAGATCTGCCACATCAATCCCATGAGAATATTTAGCATCTTGCTTGAACTGTTTTAAGTCTGTTGGTTCTCTGAAGAAGTGTATGTAACAGCCCGACATAGGTTGATAAAGAGCTATTTCCACAGGGTCTTCTGGACGACCTTCAATGTCTATCCAGGTTTTGGCACTTGGGTCAAGCTGCATCATTGAGTCTTTAAGTGTCATCAACTGAGAATAGGTTAGCCCTGTTGGAAACCCTGCTGACTGTAAAGA |
| cladeII-NP-T04 | MH887873.1 | TAATACGACTCACTATAGAGGAAGGGCTTCAATGACTGCGCTGGTCAAACCAGGTTGAGCAGGGAAAAGATCTGCCACATCAATCCCATGAGAATATTTGGCATCTTGCTTGAACTGTTTCAAGTCTGTTGGTTCTCTGAAGAAGTGTATGTAACAACCTGACATAGGTTGGTAAAGGGCTATCTCCACAGGGTCTTCTGGACGACCTTCAATGTCTATCCAGGTCTTGGCACTTGGGTCAAGCTGCATCATTGAGTCTTTAAGTGTCATCAACTGAGAATAAGTCAACCCTGTTGGGAATCCTGCTGACTGTAAAGA |
| cladeII-NP-T05 | MH887877.1 | TAATACGACTCACTATAGAGGGAGGGCTTCTATGACTGCACTAGTCAAACCAGGTTGAGCAGGGAAAAGATCTGCTACATCAATCCCATGAGAATATTTGGCATCCTGCTTGAATTGTTTCAAGTCTGTTGGTTCTCTGAAGAAGTGTATGTAACAGCCCGACATAGGTTGGTAAAGAGCTATTTCCACAGGGTCTTCTGGACGACCTTCAATGTCTATCCAGGTCTTGGCACTTGGGTCAAGCTGCATCATTGAGTCTTTAAGTGTCATCAACTGAGAATAGGTCAGCCCTGTTGGGAACCCTGCTGACTGTAAAGA |
| cladeII-NP-T06 | MK118021.1 | TAATACGACTCACTATAGAGGGAGAGCTTCAATGACTGCACTGGTTAATCCAGGTTGAGCAGAGAAAAGATCTGTTACATCAATCCCATGAGAATATTTGGCATCTTGCTTGAACTGTTTTAAGTCTGTTGGTTCTCTGAAGAAGTGTATATAGCAGCCCGACATAGGCTGGTAAAGAGCTATCTCCACAGGGTCTTCTGGACGACCCTCAATGTCTATCCAGGTTTTGGCACTTGGGTCAAGTTGCATCATTGAGTCTTTAAGTGTCATCAACTGAGAATAAGTCAGCCCTGTTGGAAACCCCGCTGACTGTAAAGA |
| cladeII-NP-T07 | MK118022.1 | TAATACGACTCACTATAGAGGGAGGGCTTCAATGACTGCACTGGTCAACCCAGGTTGAGCAGAGAAAAGATCTGTTACATCAATCCCATGAGAATATTTGGCGTCTTGCTTGAACTGTTTTAAGTCTGTTGGTTCTCTGAAGAAGTGTATATAGCAGCCTGACATAGGCTGGTAAAGAGCTATTTCCACAGGGTCTTCTGGACGACCTTCAATGTCTATCCAAGTTTTGGCGCTTGGGTCAAGCTGCATCATTGAATCTTTAAGTGTCATCAACTGAGAATAAGTCAGCCCTGTTGGAAACCCCGCTGACTGTAAAGA |
| cladeII-NP-T08 | MK107960.1 | TAATACGACTCACTATAGAGGAAGGGCTTCAATGACTGCACTGGTCAAACCAGGTTGAGCAGGGAAAAGATCCGCTACATCAATCCCATGAGAATATTTAGCATCTTGCTTGAACTGTTTTAAATCTGTTGGTTCTCTAAAGAAATGTATGTAACAGCCTGACATAGGTTGATAAAGGGCTATTTCTACAGGGTCTTCTGGACGGCCTTCAATGTCTATCCAGGTTTTAGCACTTGGGTCAAGCTGCATCATTGAGTCTTTGAGAGTCATGAGCTGTGAATAGGTCAACCCTGTTGGGAACCCTGCGGACTGCAAAGA |
| cladeII-NP-T09 | MH887857.1 | TAATACGACTCACTATAGAGGGAGGGCTTCGATGACTGCACTGGTTAATCCAGGTTGAGCCGAGAAAAGGTCTGTTACATCAATCCCATGAGAATACTTGGCATCTTGCTTGAACTGTTTTAGGTCTGTTGGTTCTCTGAAGAAGTGTATATAGCAGCCCGACATGGGCTGGTAAAGAGCTATTTCCACAGGGTCTTCTGGACGACCTTCAATGTCTATCCAGGTTTTGGCACTTGGGTCAAGCTGCATCATTGAATCTTTAAGTGTCATTAACTGAGAGTAAGTCAGCCCTGTTGGAAACCCTGCTGACTGTAAAGA |
| cladeII-NP-T10 | MH887880.1 | TAATACGACTCACTATAGAGGAAGGGCCTCAATGACTGCACTGGTTAAACCAGGTTGAGCAGGGAAAAGATCTGCCACATCAATCCCATGAGAATACTTGGCATCCTGCTTGAACTGTTTTAAATCTGTTGGTTCTCTAAAGAAATGTATGTAACAGCCTGACATGGGTTGATAAAGGGCAATCTCTACAGGGTCTTCTGGACGACCTTCAATATCTATCCAGGTTTTAGCACTTGGGTCAAGCTGCATCATTGAGTCTTTTAGAGTCATCAGCTGTGAATAAGTCAACCCTGTTGGAAATCCTGCGGACTGCAAGGA |
| cladeII-NP-T11 | MK107952.1 | TAATACGACTCACTATAGAGGAAGGGCTTCAATGACTGCACTGGTTAAACCAGGTTGAGCAGGGAAAAGGTCTGCTACATCAATCCCATGAGAATACTTGGCGTCTTGCTTGAACTGTTTTAGATCTGTTGGTTCTCTGAAGAAATGTATGTAACAGCCTGATATAGGTTGATAAAGAGCTATTTCCACAGGGTCTTCTGGACGACCCTCAATGTCTATCCAGGTTTTAGCACTTGGGTCAAGCTGCATCATTGAGTCTTTTAGAGTCATCAGCTGTGAATAAGTCAAACCTGTTGGAAACCCTGCAGACTGCAAGGA |
| cladeII-NP-T12 | OQ791495.1 | TAATACGACTCACTATAGGGGGAGGGCCTCAATGACTGCACTGGTTAGACCAGGCTGAGCAGAAAAGAGGTCTGTCACATCAATCCCATGAGAATATTTTGCATCTTGTTTGAACTGTTTTAGATCCGTTGGTTCTCTGAAGAAATGTATGTAACAGCCTGACATAGGTTGGTAAAGGGCTATTTCAACAGGGTCTTCTGGACGACCTTCAATGTCTATCCAGGTTTTGGCGCTTGGATCAAGTTGCATCATTGAATCTTTGAGTGTCATCAGTTGAGAATAGGTTAGCCCTGTTGGGAACCCTGCGGATTGCAGAGA |
| cladeII-NP-T13 | LC387470.1 | TAATACGACTCACTATAGGGGGAGAGCCTCAATGACTGCACTGGTTAGACCAGGCTGAGCAGAAAAGAGATCTGTCACATCAATCCCATGAGAATATTTGGCATCTTGTTTGAACTGTTTTAAATCCGTTGGTTCTCTGAAGAAATGTATATAACAGCCTGACATAGGTTGGTAAAGAGCTATCTCAACAGGGTCTTCTGGACGACCTTCAATGTCTATCCAGGTTTTGGCGCTTGGGTCAAGTTGCATCATTGAATCTTTGAGTGTCATCAATTGAGAATAGGTCAGCCCTGTTGGGAACCCAGCAGATTGCAGAGA |
| cladeII-NP-T14 | MK117996.1 | TAATACGACTCACTATAGGGGGAGAGCCTCAATGACTGCACTGGTTAGACCAGGCTGAGCAGAAAAGAGATCTGTCACATCAATCCCATGAGAATATTTGGCATCTTGTTTGAACTGTTTTAAATCCGTTGGTTCTCTGAAGAAATGTATATAACAGCCTGACATAGGCTGGTAAAGAGCTATCTCAACAGGGTCTTCTGGACGACCCTCAATGTCTATCCAAGTTTTGGCGCTTGGGTCAAGTTGCATCATTGAATCTTTGAGTGTCATCAGTTGGGAATAAGTTAGCCCTGTTGGGAACCCTGCAGATTGCAGAGA |
| cladeII-NP-T15 | LC387482.1 | TAATACGACTCACTATAGGGGGAGAGCCTCAATGACCGCACTGGTTAGACCAGGCTGAGCAGAAAAGAGATCTGTCACATCAATCCCATGAGAATATTTGGCATCTTGTTTGAACTGTTTTAAATCCGTTGGTTCTCTGAAGAAATGTATATAACAGCCTGACATAGGTTGGTAAAGAGCTATCTCAACAGGGTCTTCTGGACGTCCCTCAATGTCAATCCAGGTTTTGGCGCTTGGGTCAAGTTGCATCATTGAATCTTTGAGTGTCATCAGTTGAGAATAAGTTAGCCCTGTTGGGAACCCTGCAGATTGTAGAGA |
| cladeII-NP-T16 | MK107923.1 | TAATACGACTCACTATAGGGGGAGAGCCTCGATCACTGCACTGGTGAGACCAGGCTGGGCAGAGAAAAGATCTGCCACATCAATCCCGTGTGAGTACTTTGCATCTTGTTTAAACTGCTTTAAATCTGTTGGCTCTCTGAAGAAGTGTATGTAACAGCCTGAAACAGGCTGGTAAAGAGCAATCTCCACAGGGTCTTCTGGGCGGCCTTCAATGTCTATCCAAGTTTTAGCACTTGGGTCAAGCTGCATCATAGAGTCTTTAAGTGTCATCAGCTGAGAGTAGGTCAACCCTGCTGGAAATCCTGCAGACTGTAGTGA |
| cladeII-NP-T17 | MK107922.1 | TAATACGACTCACTATAGAGGAAGGGCTTCGATAACTGCACTGGTTAGACCAGGTTGAGCAGGGAAGAGATCTGCAACATCGATTCCGTGTGAGTACTTAGCATCTTGTTTGAACTGTTTCAAATCTGTTGGTTCTCTAAAAAAGTGTATGTAACAGCCTGACATAGGCTGATAGAGGGCAATTTCCACAGGATCTTCTGGGCGTCCCTCAATGTCTATCCAGGTTTTGGCACTTGGGTCAAGTTGCATCATTGAATCTTTAAGTGTCATTAGCTGAGAGTAGGTCAGCCCTGCTGGGAAGCCTGCAGATTGCAAGGA |

| | | |
|---|---|---|
| cladeII-NP-T18 | MK107966.1 | TAATACGACTCACTATAGAGGAAGAGCTTCAATAACTGCACTGGTTAGACCAGGTTGAGCGGGGAAGAGATCTGCCACATCGATTCCGTGTGAGTGCTTAGCATCTTGTTTGAACTGTTTCAAATCTGTTGGTTCTCTAAAAAAGTGTATGTAACAGCCTGACACAGGCTGATAGAGGGCAATTTCCACAGGATCTTCTGGGCGTCCCTCAATGTCTATCCAGGTTTTAGCACTTGGGTCAAGCTGCATCATTGAATCTTTGAGTGTCATTAGCTGAGAGTAGGTCAGCCCTGCTGGGAAGCCCGCAGATTGCAAGGA |
| cladeII-NP-T19 | offtarget ctrl_LCMV | TAATACGACTCACTATAGCGGAAGAGCACCTATAACTGACGAGGTCAACCCGGGTTGCGCATTGAAGAGGTCGGCAAGATCCATGCCGTGTGAGTACTTGGAATCTTGCTTGAATTGTTTTTGATCAACGGGTTCCCTGTAAAAGTGTATGAACTGCCCGTTCTGTGGTTGGAAAATTGCTATTTCCACTGGATCATTAAATCTACCCTCAATGTCAATCCATGTAGGAGCGTTGGGGTCAATTCCTCCCATGAGGTCTTTTAAAAGCATTGTCTGGCTGTAGCTTAAGCCCACCTGAGGTGGACCTGCTGCTCCAGG |
| cladeII-NP-T20 | offtarget ctrl_Lujo | TAATACGACTCACTATAGGGGGAGTCTTTCCAACACTGCTGTGGTTAGTCCAGGTTGGGTGGAGCAAAGCTGAGTGAAATCCATGCCATGACAGTACTTGCTGTCATTTTTGAATTGTTTTTGATCCGTGGGCTCTCTGTAGAAGTGGAGGCAAAGTCTTTCTTCTGGCTGGAATATTGCTATCTCCACCGGATCATCAGGTCTACCTTCAATGTCCATCCATGTTCTCCCCTTGGGGTTCAGGTTTTTCATAATGTCATCTAAGAGTTGAGATTGGCTGAAGCTCACACCCACAGGAAATTGGTGGGGGGCTTTTGCTCT |
| cladeII-NP-T21 | offtarget ctrl_Junin | TAATACGACTCACTATAGAGGCAGCAAGCCGATCACGTAACTAAGAACTCCTGGCATTGCATCTTCTATGTCCTTCATTAAGATGCCGTGAGAGTGTCTGCTACCATTTTTAAACCCTTTCTCATCATGTGGTTTTCTGAAGCAGTGAATGTACTGCTTACCTGCAGGTTGGAATAATGCCATCTCAACAGGGTCAGTGGCTGGTCCTTCAATGTCGAGCCAAAGGGTGTTGGTGGGGTCGAGTTTCCCCACTGCCTCTCTGATGACAGCTTCTTGTATCTCTGTCAAGTTAGCCAATCTCAAATTCTGACCGTTTTTT |
| cladeIV.A/B-GPC-T01 | Consensus | TAATACGACTCACTATAGCAACAACACCTGTGTGCATGCGGCATAAATCTTTATATTGATCCCACACTGCATTTTCATATTTCCTAGACTCAGCCTTGCTGAGAGCAATGTCAATCAACTTTATGTCCTTCCTGCCTTGTGAATCAAGGAGTTTCCTTATGTCTTCAGAACCCTGACAGGTGATGACCATATTTCGAGGGAGTGCATCTATAACAGCACTAGTCAAACCTGGTTGTGCAGCAAATAGGTCTGTGACATCAATCCCATGTGAATACTTAGAATCTTGTTTAAATTGCTTCAGGTCTGTGGGCTCACGGAAGAAGTGAATGTAACAACCTGAACTTGGTTGGTATAGGGCCACTTCTACCGGGTCTTCTGGTCTCCCCTCAATGTCCATCCAAGTCTTAGCATTTGGATCCAGTTGCAGCATTGCATCTTTGAGCGTCATCAGCTGAGAATAAGTGAGTC |
| cladeIV.A/B-GPC-T02 | MG812661.1 | TAATACGACTCACTATAGCAACAACACCTGTATGCATGCGGCATAAATCTTTATACTGATCCCACACTGCATTTTCATATTTCCTTGACTCAGCTTTGCTGAGGGCAATGTCAATCAACTTTATGTCCTTCCTGCCCTGGGAATCAAGGAGTTTCTTTATGTCTTCAGAACCCTGACAGGTGATAACCATGTTTCGAGGGAGTGCATCTATAACTGCACTAGTCAAACCTGGTTGTGCAGCAAACAGGTCTGTGACATCAATCCCATGTGAATACTTAGAATCTTGTTTAAATTGTTTCAAGTCTGTGGGCTCACGGAAGAAGTGAATATAGCATCCCGAACTTGGTTGGTATAGGGCCACCTCTACCGGGTCTTCTGGTCTCCCTTCGATGTCCATCCAAGTCTTAGCATTTGGATCCAGTTGCAGCATTGCTTCTTTGAGCATCATCAGCTGAGAATAAGTGAGTC |
| cladeIV.A/B-GPC-T03 | MG812663.1 | TAATACGACTCACTATAGCAACAACACCTGTGTGCATGCGGCACAAGTCTTTGCATTGATCCCACACCGCATTTTCATATTTCCTTGACTCATCCTTGCTAAGAGCAATGTCAATCAACTTTATGTCCTTTCTGCCTTGTGAATCAAGGAGTTTCCTTATGTCTTCGGAACCCTGACAGGTGATAACCATATTTCGAGGAAGTGCATCTATGACAGCACTAGTCAGACCTGGTTGTGCAGCAAATAGGTCTGTGACATCAATCCCATGTGAATACTTAGAATCCTGCTTAAATTGCTTCAGATCTGTTGGCTCACGGAAAAAGTGAATGTAACAACCTGAACTTGGCTGGTATAGGGCCACTTCTACCGGGTCTTCTGGTCTCCCCTCAATGTCCATCCAAGTCTTGGCATTTGGATCCAGTTGCAACATTGCATCTTTGAGTGTCATCAGTTGAGAATAAGTGAGAC |
| cladeIV.A/B-GPC-T04 | MG812669.1 | TAATACGACTCACTATAGCAACAACACCTGTGTGCATACGGCATAAATCTTTATATTGATCCCACACTGCATTTTCATATTTCCTAGACTCAGCTTTGTTGAGGGCAATGTCAATCAACTTTATGTCCTTCCTACCCTGTGAATCGAGGAGTTTCTTTATGTCCTCAGAACCCTGACAGGTGATAACCATGTTTCGAGGGAGTGCATCTATAACTGCACTGGTCAAGCCTGGTTGTGCAGCAAATAGGTCTGTGACATCAATCCCATGTGAATACTTAGAATCTTGTTTAAATTGTTTCAGGTCTGTGGGTTCACGGAAGAAGTGAATGTAACAACCTGAACTTGGTTGGTATAGGGCCACCTCTACCGGATCTTCTGGTCTCCCCTCGATGTCCATCCAAGTCTTGGCATTCGGATCCAATTGCAGCATTGCTTCTTTAAGCATCATCAGCTGAGAGTAAGTGAGTC |
| cladeIV.A/B-GPC-T05 | MG812673.1 | TAATACGACTCACTATAGCAACAACACCTGTGTGCATACGGCACAAATCTTTATATTGATCCCACACTGCATTTTCATATTTCCTTGACTCAGCTTTGCTGAGGGCAATGTCAATCAACTTTATGTCCTTCCTGCCCTGGGAATCAAGGAGTTTCTTTATGTCCTCAGAACCCTGACAGGTGATGACCATGTTTCGAGGAAGTGCATCTATAACTGCACTAGTCAAACCTGGTTGTGCAGCAAATAGGTCTGTGACATCAATCCCATGTGAATACTTAGAATCTTGTTTAAATTGTTTCAAGTCTGTGGGTTCACGGAAGAAGTGAATGTAGCATCCTGAACTTGGTTGGTATAGGGCCACCTCTACCGGGTCTTCTGGTCTTCCCTCGATGTCCATCCAAATCTTAGCATTTGGATCTAACTGCAGCATTGCTTCTTTGAGCATCATCAGCTGAGAATAAGTGAGTC |
| cladeIV.A/B-GPC-T06 | MH215279.1 | TAATACGACTCACTATAGCAACAACACCTGTGTGCATGCGGCACAGATCTTTGCATTGATCCCACACCGCATTTTCATATTTCCTTGACTCAGTCTTGCTAAGAGCAATGTCAATCAACTTCATGTCCTTTCTGCCTTGTGAATCAAGGAGTTTCCTTATGTCTTCGGAACCCTGACAGGTGATAACCATATTTCGGGGAAGTGCGTCTATGACAGCACTAGTCAGACCTGGTTGTGCAGCAAATAGGTCTGTGACATCAATCCCATGTGAATACTTAGAATCCTGCTTAAATTGCTTCAGATCTGTTGGCTCACGGAAAAAGTGAATGTAACAACCTGAACTTGGTTGGTATAGGGCCACTTCTACCGGGTCTTCTGGTCTCCCCTCAATGTCCATCCAAGTCTTAGCATTTGGGTCCAGTTGCAACATTGCATCTTTGAGTGTCATCAGTTGAGAATAAGTGAGAC |
| cladeIV.A/B-GPC-T07 | MH215289.1 | TAATACGACTCACTATAGCCACAACACCTGTATGCATGCGGCATAAATCTTTATATTGATCCCACACTGCATTTTCATATTTCCTAGACTCAGCCTTGCTGAGGGCAATGTCAATCAACTTTATGTCCTTCCTACCCTGTGAGTCAAGGAGTTTCTTTATGTCCTCAGAACCCTGACAAGTAATAACCATGTTTCGAGGGAGTGCATCTATGACTGCACTAGTCAAACCTGGTTGTGCAGCAAATAGGTCTGTGACATCAATCCCATGTGAATACTTAGAATCTTGTTTAAATTGTTTCAGATCTGTGGGTTCACGGAAGAAGTGAATGTAACAACCTGAACTAGGTTGGTATAGAGCCACTTCCACTGGGTCTTCTGGTCTTCCCTCGATATCCATCCAAATCTTAGCATTCGGATCCAGTTGCAGCATTGCTTCCTTGAGCATCATCAGCTGAGAATAAGTGAGTC |
| cladeIV.A/B-GPC-T08 | MG812655.1 | TAATACGACTCACTATAGCAACAACACCTGTGTGCATGCGGCACAGGTCTTTGCATTGATCCCACACCGCATTTTCATATTTCCTTGACTCATCCTTGCTAAGAGCAATGTCAATCAATTTTATGTCCTTTCTGCCTTGTGAATCAAGGAGTTTCCTTATGTCTTCAGAACCCTGACAGGTGATAACCATATTTCGAGGAAGTGCGTCTATGACAGCACTAGTCAGACCTGGTTGTGCAGCAAATAGGTCTGTGACATCAATCCCATGTGAATACTTAGAATCCTGCTTAAATTGCTTCAAATCCGTTGGCTCACGGAAAAAGTGAATGTAACAACCTGAACTTGGCTGGTATAGGGCCACTTCTACCGGGTCTTCTGGTCTCCCCTCAATGTCCATCCAAGTCTTGGCATTTGGATCCAGTTGCAACATTGCATCTTTGAGTGTCATCAGTTGAGAATAAGTGAGAC |
| cladeIV.A/B-GPC-T09 | MG812677.1 | TAATACGACTCACTATAGCAACAACACCTGTGTGCATGCGGCACAGGTCTTTGCATTGATCCCACACTGCATTTTCATATTTCCTTGACTCATCCTTACTAAGAGCAATGTCAATCAACTTTATGTCCTTTCTGCCTTGTGAATCAAGGAGTTTCCTTATGTCTTCGGAACCCTGACAGGTGATAACCATATTCCGAGGAAGTGCGTCTATGACAGCACTAGTCAGACCCGGTTGTGCAGCAAATAGGTCTGTGACATCAATCCCATGTGAATACTTAGAATCCTGCTTAAATTGCTTCAGATCTGTTGGCTCACGGAAAAAGTGAATGTAACAACCTGAACTTGGCTGGTATAGGGCCACTTCTACCGGGTCTTCTGGTCTCCCCTCAATGTCCATCCAGGTCTTGGCATTTGGATCCAGTTGCAACATTGCATCTTTGAGTGTCATCAGTTGAGAATAAGTGAGAC |
| cladeIV.A/B-GPC-T10 | MH215281.1 | TAATACGACTCACTATAGCAACAACACCTGTGTGCATACGGCATAAATCCTTATACTGATCCCACACTGCATTTTCATATTTCCTTGACTCAGCTTTGCTGAGGGCAATGTCAATCAACTTTATGTCCTTCCTGCCCTGGGAATCAAGGAGTTTCTTTATGTCCTCAGAACCTTGACAGGTGATAACCATGTTTCGAGGGAGTGCATCTATAACTGCACTAGTCAAACCTGGTTGTGCAGCAAATAGGTCTGTGACATCAATCCCATGTGAATACTTGGAATCTTGTTTGAATTGTTTCAAGTCTGTGGGTTCGCGGAAGAAGTGAATATAACAACCCGAACTTGGTTGGTATAGGGCCACCTCTACCGGGTCTTCTGGTCTTCCCTCGATGTCCATCCAAATCTTAGCATTTGGATCCAATTGCAGCATTGCTTCTTTGAGCATCATTAGCTGGGAATAAGTGAGTC |
| cladeIV.A/B-GPC-T11 | MH215283.1 | TAATACGACTCACTATAGCAACGACACCTGTGTGCATACGGCACAAATCTTTATATTGATCCCATACTGCATTTTCATATTTCCTTGACTCAGCTTTGCTGAGGGCAATGTCAATCAACTTTATGTCCTTCCTGCCCTGGGAATCAAGGAGTTTCTTTATGTCCTCAGAACCCTGACAGGTGATGACCATGTTTCGAGGGAGTGCATCTATAACTGCACTAGTCAAACCTGGTTGTGCAGTAAATAGGTCTGTGACATCAATCCCATGTGAATACTTAGAATCTTGTTTAAATTGCTTCATGTCTGTGGGTTCACGGAAGAAGTGAATATAGCATCCTGAACTCGGTTGGTATAGGGCCACCTCTACTGGGTCTTCTGGTCTTCCCTCGATATCCATCCAAATCTTAGCACTTGGATCCAACTGCAGCATTGCTTCTTTGAGCATCATTAGCTGAGAATAAGTGAGTC |
| cladeIV.A/B-GPC-T12 | MG812665.1 | TAATACGACTCACTATAGCAACAACACCTGTGTGCATACGGCATAAATCTTTATACTGATCCCACACTGCATTTTCATATTTCCTTGATTCAGCTTTACTGAGGGCAATGTCAATCAACTTTATGTCCTTCCTGCCCTGGGAATCAAGGAGTTTCTTTATGTCCTCAGAACCCTGACAGGTGATAACCATATTTCGAGGGAGTGCATCTATAACTGCACTAGTCAAACCTGGCTGTGCAGCAAATAGGTCTGTGACATCAATCCCATGTGAATACTTTGAATCTTGTTTAAATTGTTTTAAGTCTGTGGGTTCACGGAAGAAGTGAATATAGCAAGCCGAACTTGGTTGATATAGGGCCACTTCTACAGGGTCTTCTGGTCTTCCTTCGATGTCCATCCAAGTCTTAGCATTTGGATCCAATTGCAGCATTGCTTCTTTGAGCATCATCAGCTGGGAATAAGTGAGTC |
| cladeIV.A/B-GPC-T13 | MG812653.1 | TAATACGACTCACTATAGCAACAACACCTGTGTGCATGCGGCACAAGTCTTTGCATTGATCCCACACCGCATTTTCATATTTCCTTGACTCAATCTTGCCAAGAGCAATGTCAATCAACTTTATGTCCTTTCTGCCTTGTGAATCAAGGAGTTTCCTTATGTCTTCGGAACCCTGACAAGTGATAACCATATTTCGAGGAAGTGCGTCTATGACAGCACTAGTCAGACCTGGTTGTGCAGCAAATAGGTCTGTGACATCAATTCCATGTGAATACTTAGAATCCTGCTTGAATTGCTTCAGGTCTGTTGGCTCACGGAAAAAGTGAATGTAACAACCTGAACTTGGCTGATATAGGGCCACTTCTACCGGGTCTTCTGGTCTCCCCTCAATGTCCATCCAAGTCTTGGCATTTGGATCCAGTTGCAACATTGCATCTTTGAGTGTCATCAATTGAGAATAAGTGAGAC |
| cladeIV.A/B-GPC-T14 | MG812667.1 | TAATACGACTCACTATAGCAACAACACCTGTGTGCATGCGGCATAAGTCTTTGTACTGATCCCATACTGCATTCTCATATTTCCTAGATTCAGCCTTGCTGAGAGCAATGTCAATCAGCTTTATATCCTTCCTACCTTGTGAATCAAGGAGTTTCTTTATGTCTTCAGAACCCTGACAGGTGATGACCATATTTCGAGGGAGTGCGTCTATAACAGCACTAGTCAAACCTGGTTGCGCAGCAAATAAGTCTGTGACATCAATTCCATGTGAGTACTTAGAGTCTTGTTTAAATTGCTTCAGATCTGTAGGCTCACGGAAAAAGTGGATGTAACAGCCTGAACTCGGTTGGTATAAGGCTACTTCTACCGGATCTTCTGGCCTCCCTTCAATGTCCATCCAGGTCTTGGCATTTGGATCTAATTGTAGCATTGCATCCTTGAGCGTCATTAGTTGGGAATAAGTGAGTC |
| cladeIV.A/B-GPC-T15 | MG812632.1 | TAATACGACTCACTATAGCAACAACACCAGTGTGCATGCGGCACAAATCTTTATATTGATCCCATACTGCATTCTCATACTTCCTGGATTCGGCCTTGCTGAGAGCAATGTCAATCAACTTTATGTCCTTTCTGCCTTGTGAGTCAAGGAGCTTCTTTATGTCTTCAGAACCTTGACAGGTGATGACCATATTTCGAGGAAGTGCATCTATGACAGCGCTGGTCAGACCTGGCTGTGCAGCAAATAGGTCTGTGACATCAATTCCATGCGAGTATTTAGAATCTTGTTTGAATTGCTTCAGGTCTGTGGGCTCACGGAAAAAGTGGATGTAACAACCTGAACTTGGTTGATATAGGGCCACTTCTACCGGATCTTCTGGTCTCCCCTCAATATCCATCCAAGTCTTGGCACTTGGATCCAACTGCAGCATTGCTTCTTTGAGCATCATCAACTGGGAATAAGTAAGTC |

| | | |
|---|---|---|
| cladeIV.A/B-GPC-T16 | MG812670.1 | TAATACGACTCACTATAGCAACAACACCTGTGTGCATACGGCACAAATCTTTATATTGATCCCATACTGCATTCTCATATCTTCTAGACTCAACCTTGCTGAGAGCAATATCAATCAACTTTATATCCTTCCTACCTTGTGAATCAAGGAGTTTCTTTATGTCTTCAGAACCCTGACAAGTGATGACCATATTTCGAGGAAGTGCGTCTATAACAGCACTGGTCAAGCCTGGTTGTGCAGCAAACAAGTCTGTGACATCAATTCCATGTGAGTATTTAGAATCTTGTTTAAACTGCTTCAGATCAGTAGGCTCACGGAAAAAGTGGATGTAACAGCCTGAACTCGGTTGGTATAGTGCCACTTCTACCGGGTCTTCTGGCCTCCCCTCGATGTCCATCCAGGTCTTAGCATTTGGATCCAATTGTAGCATTGCATCTTTGAGTGTCATTAGTTGGGAATAAGTAAGTC |
| cladeIV.A/B-GPC-T17 | MH215287.1 | TAATACGACTCACTATAGCAACAACACCTGTGTGCATGCGACATAGGTCTTTGTGTTGATCCCACACTGCATTCTCATACTTTCTAGACTCAGTTTTGCTAAGGGCAATGTCAATCAACTTTATGTCCTTCCTGCCTTGCGAATCAAGGAGTTTCCTTATGTCTTCAGAACCCTGACAAGTGATGACCATATTTCTAGGAAGTGTGTCTATAACAGCACTGGTTAGACCTGGTTGTGCAGCAAATAAGTCTGTGACATCAATCCCATGTGAATACTTAGAATCCTGTTTAAATTGCTTCAAATCTGTAGGCTCACGAAAAAAGTGAATGTAACAACCTGAACTTGGTTGGTATAGGGCTACTTCCACCGGGTCTTCTGGTCTCCCTTCGATGTCCATCCAAGTCTTGGCGTTCGGATCCAATTGCAACATTGCATCTTTGAGCGTCATCAATTGGGAATAAGTGAGAC |
| cladeIV.A/B-GPC-T18 | MG812650.1 | TAATACGACTCACTATAGCAACAACACCTGTGTGCATGCGGCACAAGTCTTTGTATTGATCCCACACTGCATTCTCATATTTTCTAGATTCAGTTTTACTGAGGGCAATGTCAATCAATTTTATGTCCTTTCTGCCTTGTGAATCAAGGAGTTTCCTTATATCTTCAGAACCCTGACAGGTGATGACCATATTTCGAGGAAGTGTGTCTATCACAGCACTGGTCAGACCTGGTTGTGCAGCGAATAGGTCTGTGACATCAATCCCGTGTGAATACTTAGAATCCTGTTTAAACTGCTTCAGATCTGTAGGCTCACGAAAGAAGTGAATGTAACAACCTGAACTTGGCTGATATAGAGCCACTTCCACCGGGTCTTCTGGTCTTCCTTCGATGTCCATCCATGTCTTGGCGTTTGGGTCCAATTGCAACATTGCATCTTTGAGCGTCATCAGCTGGGAATAAGTGAGAC |
| cladeIV.A/B-GPC-T19 | MG812657.1 | TAATACGACTCACTATAGCAACAACACCTGTGTGCATGCGGCACAAGTCTTTGTACTGATCCCATACTGCATTCTCATATTTCCTAGATTCAGCCTTGCTGAGAGCAATGTCAATCAGCTTTATATCCTTCCTACCTTGTGAATCAAGGAGTTTCTTTATATCTTCAGAACCCTGACAGGTGATGACCATATTTCGAGGGAGTGCGTCTATAACAGCACTGGTCAAACCTGGCTGCGCAGCAAACAAGTCTGTGACATCAATTCCATGTGAGTACTTAGAGTCTTGTTTAAATTGCTTTAGATCTGTGGGCTCACGGAAAAAGTGGATGTAACAGCCCGAACTCGGTTGGTATAAGGCTACTTCCACCGGATCTTCTGGCCTTCCCTCGATGTCCATCCAGGTCTTGGCATTTGGATCCAATTGCAGCATTGCATCCTTGAGCGTCATTAGTTGGGAATAGGTGAGCC |
| cladeIV.A/B-GPC-T20 | MG812679.1 | TAATACGACTCACTATAGCAACAACACCAGTGTGCATGCGGCATAAGTCTTTGTACTGATCCCACACTGCATTCTCATATTTTCTAGATTCAATTTTGTTAAGAGAAATGTCAATCAACTTTATGTCCTTCCTGCCTTGTGAGTCAAGGAGTTTCCTTATGTCCTCGGAGCCCTGACAAGTGATGACCATGTTTCGAGGTAATGTGTCTATGACAGCACTGGTCAAACCTGGTTGTGCAGCAAATAGGTCTGTGACATCAATCCCATGTGAATACTTAGAATCTTGCTTAAATTGCTTCAGATCTGTAGGCTCACGAAAAAAGTGGATGTAACAGCCTGAACTCGGCTGGTATAGGGCTATTTCTACTGGGTCTTCTGGTCTCCCTTCGATGTCCATCCAAGTTTTGGCGTTTGGATCCAGTTGCAACATTGCATCTTTGAGTGTCATCAGCTGGGAATAAGTAAGAC |
| cladeIV.A/B-GPC-T21 | MG812636.1 | TAATACGACTCACTATAGCAACAACACCTGTATGCATGTGGCATAAATCTTTATATTGATCCCAGACTGCATTCTCATACTTTCTGGAATCTGTCTTGCTGAGAGCAATGTCAATCAACTTGATATCCTTCCTTCCTTGTGACTCAAGGAGCTTCCTTATGTCATCAGACCCCTGACAGGTCATGACCATGTTTCGGGGGAGTGCCTCAATAACAGCACTGGTCAAACCTGGCTGTGCAGCAAAAAGGTCTGTAACATCAATTCCGTGTGAATACTTAGCATCCTGCTTGAACTGCTTTAGGTCAGTGGGTTCACGGAAGAAGTGAATGTAACAGCCTGAACTTGGCTGATATAGGGCAATTTCTACTGGATCTTCAGGTCTTCCCTCAATGTCCATCCAGGTCTTAGCATTTGGATCAAGTTGCAGCATTGCATCCTTGAGAGTCATGAGCTGAGAATAGGTGAGCC |
| cladeIV.A/B-GPC-T22 | MH215285.1 | TAATACGACTCACTATAGCAACGACACCTGTATGCATGTGGCATAAATCTTTATATTGATCCCAGACTGCATTCTCATACTTTCTGGAATCTGTCTTACTGAGGGCAATGTCAATCAACTTGATATCCTTCCTTCCTTGTGACTCAAGGAGCTTCCTTATATCATCAGACCCCTGACAGGTCATGACCATGTTTCGGGGGAGTGCCTCAATAACAGCACTGGTCAAACCTGGCTGTGCAGCAAAAAGGTCTGTGACATCAATTCCATGTGAATACTTAGCATCCTGCTTGAACTGCTTTAGGTCAGTAGGCTCACGGAAGAAGTGGATGTAACAGCCTGAGCTTGGCTGGTATAGGGCAATTTCCACCGGATCTTCAGGTCTTCCTTCAATGTCCATCCAGGTCTTAGCGTTTGGATCAAGTTGCAGCATGGCATCCTTGAGAGTCATAAGCTGAGAATAGGTGAGCC |
| cladeIV.A/B-GPC-T23 | MG812631.1 | TAATACGACTCACTATAGCAACGACACCTGTGTGCATATGGCATAGATCTTTGTACTGGTCCCAGACTGCATTTTCATACTTTCTAGAATCAGTCTTGCTGAGAGCGATGTCAATCAACTTGATGTCCTTCCTCCCTTGTGATTCAAGGAGTTTCCTTATGTCATCAGATCCTTGACAAGTGATGACCATGTTCCGAGGGAGTGCATCTATAACAGCACTAGTTAAACCTGGTTGTGCAGCAAAAAGGTCTGTTACATCGATTCCATGTGAGTACTTAGCATCCTGCTTAAACTGCTTCAAGTCGGTAGGTTCACGGAAGAAGTGAATGTAGCAACCTGAACTTGGCTGATAGAGGGCAATCTCCACCGGATCTTCAGGTCTTCCCTCAATATCCATCCAGGTCTTAGCATTAGGATCAAGCTGCAGCATTGAATCCTTAAGGGCCATAAGTTGAGAGTAAGTAAGTC |
| cladeIV.A/B-GPC-T24 | KM821798.1 | TAATACGACTCACTATAGCAACAATACCTGTGTGCATGTGGCATAAGTCTTTGTACTGGTCCCAGACTGCGTTCTCATACTTCCTAGAATCAGTTTTGCTGAGAGCAATATCAATCAGCTTGATATCTTTTCTTCCCTGTGATTCAAGAAGTTTTCTTATGTCATCAGAACCCTGACAGGTGATGACCATGTTCCGGGGGAGTGCTTCTATTACAGCACTAGTTAGTCCTGGCTGTGCAGCAAAAAGGTCTGTGACATCAATTCCATGTGAATACTTAGCATCTTGTTTAAACTGTTTTAGGTCAGTGGGTTCACGGAAGAAATGAATATAGCAACCTGAACTTGGCTGATAGAGAGCAATCTCCACCGGATCTTCAGGTCTTCCTTCAATGTCCATCCAGGTCTTAGCATTTGGATCAAGCTGCAGCATTGCATCCTTAAGGGTCATGAGCTGAGAATAAGTGAGCC |
| cladeIV-GPC-T01 | Consensus | ATTGTCTGACCAGATGGATGCTAATTGAGGCTGAACTAAAATGCTTCGGGAACACAGCTGTGGCAAAATGTAATGAGAAGCATGATGAGGAATTTTGTGACATGCTGAGGCTGTTTGACTTCAACAAACAAGCCATTCAAAGGTTGAAAGCTGAAGCACAAATGAGCATTCAGTTGATCAACAAAGCAGTAAATGCTTTGATAAATGACCAACTTATAATGAAGAACCATCTACGGGACATCATGGGGATTCCATACTGTAATTACAGCAAGTATTGGTACCTCAACCACACAACTACTG |
| cladeIV-GPC-T02 | OR041679.1 | ATTGTCTAACTAGATGGATGCTAATTGAAGCTGAACTAAAGTGCTTTGGGAACACAGCTGTGGCAAAATGTAATGAGAAGCATGATGAGGAATTTTGTGACATGCTGAGGCTGTTTGACTTTAACAAACAAGCCATTCAAAGGTTGAAAGCTGAAGCGCAAATGAGCATTCAGTTGATCAACAAAGCAGTAAATGCTTTGATAAATGACCAACTTATAATGAAGAACCATCTACGGGACATTATGGGGATTCCATACTGTAATTACAGCAAGTATTGGTACCTCAACCACACAATTACTG |
| cladeIV-GPC-T03 | KM821804.1 | ATTGTCTGACAAGGTGGATGCTAATTGAAGCTGAATTGAAATGCTTCGGGAACACAGCTGTGGCAAAATGTAATGAGAAACATGATGAGGAATTTTGTGACATGCTGAGGCTGTTTGACTTCAACAAACAAGCCATTCAAAGGTTAAGAGCTGAGGCACAAATGAGCATTCAGTTGATTAACAAAGCAGTGAATGCTTTGATAAATGACCAACTAATAATGAAGAACCATCTACGGGACATCATGGGGATTCCATACTGTAATTACAGCAAGTACTGGTACCTTAACCACACAACTACTG |
| cladeIV-GPC-T04 | KM821859.1 | ATTGTCTGACCAGATGGATGCTGATTGAGGCTGAACTGAAATGCTTCGGGAATACAGCTGTGGCAAAGTGTAATGAGAAACACGATGAGGAATTTTGTGATATGCTGAGGCTGTTTGACTTCAACAAACAAGCCATTCAAAGGTTAAAAGCTGAGGCACAAATGAGCATTCAGTTGATCAACAAAGCAGTAAATGCTCTAATAAATGACCAACTAATAATGAAGAACCATCTACGGGACATCATGGGAATTCCATACTGTAATTACAGCAAGTACTGGTACCTCAACCACACAACTACTG |
| cladeIV-GPC-T05 | KM821800.1 | ACTGTCTGACCAGGTGGATGCTAATTGAAGCTGAACTGAAATGCTTTGGCAACACAGCTGTAGCAAAATGTAATGAGAAACATGATGAAGAATTCTGTGACATGCTAAGGCTGTTTGACTTCAATAAACAAGCTATTCAGAGGTTGAAAGCCGAAGCACAAATGAGTATTCAGTTGATCAACAAAGCAGTGAATGCTTTGATAAATGACCAACTAATAATGAAAAACCATCTACGGGACATCATGGGGATTCCATACTGCAATTACAGCAAGTACTGGTATCTCAACAACACAGCCACTG |
| cladeIV-GPC-T06 | KM821894.1 | ATTGTCTGACTAGATGGATGCTAATTGAGGCTGAACTAAAATGCTTCGGGAACACAGCTGTGGCAAAATGCAATGAGAAACATGACGAAGAATTCTGTGATATGCTGAGGCTGTTTGACTTCAACAAACAGGCCATTCAAAGGTTAAAAGCCGAAGCACAAATGAGCATTCAGTTAATTAACAAGGCAGTAAATGCTCTGATAAATGATCAACTAATAATGAAGAACCATCTACGGGATATTATGGGAATTCCATACTGTAATTACAGCAAATACTGGTACCTCAACCACACAACTACTG |
| cladeIV-GPC-T07 | KM821904.1 | ACTGTCTGACCAGATGGATGCTAATTGAAGCTGAACTTAAATGTTTCGGCAACACAGCTGTAGCTAAATGTAATGAGAAGCATGATGAAGAATTCTGTGACATGCTGAGGCTATTTGATTTCAACAAACAAGCTATCCAAAGGTTAAAGACTGAAGCACAAATGAACATTCAGTTGATCAACAAGGCTGTGAACGCTTTAATAAATGATCAATTGATAATGAAAAACCATCTGCGGGATATCATGGGGATTCCATATTGTAACTACAGCAAGTACTGGTATCTCAACAACACAGCCACTG |
| cladeIV-GPC-T08 | KM821798.1 | ACTGTCTAACTAGGTGGATGCTGATTGAAGCTGAATTGAAATGCTTTGGCAACACAGCTGTGGCCAAATGTAATGAAAAGCATGATGAGGAATTTTGTGATATGTTGAGACTGTTTGACTTCAACAAACAAGCCATTCAAAGGCTGAAAGCAGAAGCACAGATGAGCATCCAGCTGATCAATAAAGCGGTAAATGCCTTGATAAATGACCAACTAATAATGAAAAACCATCTGCGAGACATTATGGGGATTCCATACTGTAACTACAGCAAGTATTGGTATCTCAACCACACAGTCACTG |
| cladeIV-GPC-T09 | MG812648.1 | ACTGTTTGACCAGGTGGATGCTGATTGAAGCTGAGTTGAAGTGCTTTGGCAACACAGCTGTGGCTAAGTGTAATGAGAAGCATGATGAGGAGTTTTGTGACATGCTGAGGCTATTTGACTTCAACAAACAAGCCATCCAAAGATTGAAAACTGAGGCTCAGATGAGTATACAACTGATCAACAAGGCAGTAAATGCTCTGATAAATGATCAGCTAATAATGAAGAACCATTTGCGAGACATTATGGGGATCCCATACTGTAATTACAGCAGATACTGGTATCTTAACCACACAGTCACCG |
| cladeIV-GPC-T10 | MG812632.1 | ACTGTTTAACCAGATGGATGTTGATTGAAGCTGAATTGAAATGCTTTGGGAACACGGCAGTAGCAAAATGCAATGAGAAGCACGATGAGGAATTCTGTGACATGCTGAGACTATTTGACTTCAACAAGCAGGCCATCCAGAGGCTAAAAGCTGAAGCGCAAATGAGCATACAGTTGATCAACAAAGCAGTAAATGCTTTAATAAACGATCAGCTGATCATGAAGAATCATCTACGGGACATCATGGGGATACCATACTGCAATTACAGCAAATACTGGTACCTTAATCACACAAGCACTG |
| cladeIV-GPC-T11 | MG812657.1 | ACTGTTTAACGAGATGGATGTTAATCGAGGCTGAGTTAAAATGCTTCGGGAACACGGCGGTGGCAAAATGCAATGAAAAACACGACGAGGAATTCTGTGACATGCTGAGGCTATTTGACTTCAACAAACAGGCCATTCAGAGATTGAAGACCGAAGCACAAATGAGCATACAACTGATTAACAAAGCAGTGAATGCTTTGATAAATGACCAGTTGATAATGAAGAACCATTTGCGAGATATCATGGGGATACCATACTGTAATTACAGCAAATACTGGTACCTTAATCATACGGGCACTG |
| cladeIV-GPC-T12 | MH215289.1 | ATTGTCTAACCAGATGGATGTTAATTGAGGCTGAATTAAAATGCTTTGGTAATACAGCGGTAGCAAAATGCAATGAAAAACACGACGAGGAATTCTGTGACATGCTGAGACTATTTGATTTCAACAAGCAGGCCATTCAGAGATTGAAGGCTGAAGCACAAATGAGCATACAGTTGATCAACAAGGCAGTGAATGCTCTGATAAATGACCAGCTAATCATGAAAAACCATCTACGGGACATTATGGGGATACCATACTGTAATTACAGCAAATACTGGTACCTTAATCACACGGGCACAG |
| cladeIV-NP-T01 | Consensus | TAATACGACTCACTATAGGTTACAGGACGACTCTAGGTGTTGATGTTCTGAACACCATGTCTCTGGGCAGCACTGCTCTCAAAACCGATGTGTTCAGTCCTCCTGACACTGCTGCATCAAACATGATGCAGTCCATTAGTGCACAGTGAGGGGTTATTTCCTCTTTACCGCCTCTTTTCTTCTTTTCAACAACAACACCTGTGTGCATGTGGCATAAGTCTTTATACTGATCCCAGACTGCATTTTCATACTTCCTGGAATCAGTTTTGCTGAGGGCAATGTCAATTAGTTTGATGTCTTTTCTTCCTTGTGATTCAAG |

| | | |
|---|---|---|
| cladeIV-NP-T02 | KY425643.1 | TAATACGACTCACTATAGGTTACAGAACGACTCTAGGTGTCGATGTTCTGAACACCATATCTCTGGGCAGCACTGCTCTCAAAACCGATGTGTTCAGTCCTCCTGACACTGCTGCATCAAACATGATGCAGTCCATTAGTGCACAGTGAGGGGTTATTTCCTCTTTACCGCCTCTTTTCTTCTTTTCAACAACGACACCTGTGTGCATGTGGCATAAGTCTTTATACTGGTCCCAGACTGCATTTTCATACTTCCTGGAATCAGTTTTGCTGAGGGCAATATCAATTAGTTTAATGTCTTTTCTTCCTTGTGATTCAAG |
| cladeIV-NP-T03 | KM821806.1 | TAATACGACTCACTATAGGTTACAGGACGACTCTAGGTGTTGATGTTCTGAATACCATGTCTCTGGGCAGCACTGCTCTCAAAACCAATGAGTTCAGTCCTCCTGACACTGCTGCATCAAACATGATGCAGTCCATTAGTGCACAGTGAGGGGTTATTTCCTCTTTACCGCCTCTTTTCTTCTTTTCAACAACGACACCTGTGTGCATGTGGCACAAGTCTTTATACTGATCCCAGACTGCATTCTCATACTTCCTGGAATCAGTTTTGCTAAGGGCAATGTCAATTAATTTGATGTCCTTTCTTCCTTGTGATTCAAG |
| cladeIV-NP-T04 | KM821830.1 | TAATACGACTCACTATAGGTTACAGGACGACTCTAGGTGTCGATGTCCTGAACACCATATCTCTAGGCAGCACTGCTCTCAGAACCGATGTGTTCAGTCCCCCTGACACTGCTGCATCAAACATGATGCAGTCCATTAGTGCACAGTGAGGGGTTATTTCCTCTTTTCCGCCTCTTTTCTTCTTTTCAACAACGACACCTGTGTGCATGTGGCATAAGTCCTTATACTGATCCCAAACTGCATTTTCATACTTCCTGGAATCAGTTTTGCTAAGGGCAATATCAATCAGTTTGATGTCTTTCCTACCTTGCGATTCAAA |
| cladeIV-NP-T05 | KM821822.1 | TAATACGACTCACTATAGGTTACAGGACGACCTTAGGTGTTGATGTTCTAAACACCATGTCTCTGGGCAACACTGCTCTCAGAACTAGCGTGTTCAATCCTCCTGACACTGCTGCATCAAACATGATGCAGTCCATTAAAGCACAGTGAGGGGTTATTTCCTCTTTGCCACCTCTTTTCTTCTTTTCAACAACGACACCCGTGTGCATGTGGCACAGGTCCTTATATTGATCCCAAACTGCATTTTCATACTTTCTGGAATCAATCTTGCTGAGGGCAATGTCAATTAGTTTAATGTCTTTTCTCCCCTGTGATTCAAG |
| cladeIV-NP-T06 | KM821872.1 | TAATACGACTCACTATAGGTTACAGGACGACCTTGGGTGTAGATGTTCTAAACACCATGTCTCTAGGTAGCACTGCCCTCAGAACCAATGTGTTCAATCCTCCTGACACTGCTGCATCAAACATAATGCAATCCATTAGAGCACAGTGTGGGGTTATTTCCTCTTTGCCACCTCTTTTCTTCTTTTCAACAACAACTCCTGTATGCATATGGCATAAATCTTTATATTGGTCCCAAACTGCATTTTCATACTTTCTAGAGTCAACTTTGCTGAGGGCAATGTCAATTAGTTTAATATCTTTTCTTCCTTGTGATTCAAG |
| cladeIV-NP-T07 | OR113006.1 | TAATACGACTCACTATAGGTTATAGGACAACCTTGGGTGTTGATGTTCTGAACACCATGTCTCTGGGCAGTACTGCTCTCATAACCTGTGCATTCAATCCTCCCGACACTGCTGCATCAAACATGATGCAATCCAATAGAGCGCAGTGAGGGGTAATCTCCTCTTTGCCACCCTTCTTTTTCTTCTCGACAACGACACCTGTGTGCATTTGACACAAGTCTTTGTACTGATCCCAGACTGCGTTCTCAAACTTCCTAGAATCAGTTTTGCTGAGAGCAATATCGATGAGCTTGATGTCTTTTCTTCCCTGTGATTCAAG |
| cladeIV-NP-T08 | MG812648.1 | TAATACGACTCACTATAGGTTACAGGACGACTTTGGGTGTTGATGTTCTAAACACCATGTCTCTGGGTAGCACTGCTCTCAGAACTGATGTGTTCAATCCTCCTGACACTGCTGCATCAAACATGATGCAGTCCATTAGAGCACAGTGAGGGGTTATTTCCTCTTTGCCACCCTTCTTCTTCTTTTCAACAACAACACCTGTATGCATGTGGCATAAATCTTTATATTGATCCCAGACTGCATTCTCATACTTTCTGGAATCTGTCTTGCTGAGAGCAATGTCAATCAACTTGATATCCTTCCTTCCTTGTGACTCAAG |
| cladeIV-NP-T09 | MH215285.1 | TAATACGACTCACTATAGGTTACAGGACGACTTTGGGTGTTGATGTTCTAAACACCATGTCTCTGGGTAGCACTGCTCTCAGAACTAATGTGTTCAATCCTCCTGACACTGCTGCATCAAACATAATGCAGTCCATTAGAGCACAGTGAGGGGTTATTTCCTCTTTGCCACCCTTCTTCTTCTTCTCAACAACGACACCTGTATGCATGTGGCATAAATCTTTATATTGATCCCAGACTGCATTCTCATACTTTCTGGAATCTGTCTTACTGAGGGCAATGTCAATCAACTTGATATCCTTCCTTCCTTGTGACTCAAG |
| cladeIV-NP-T10 | MG812631.1 | TAATACGACTCACTATAGGTTACAGGACGACCCTGGGTGTTGATGTTCTGAACACCATGTCTCTAGGTAGTACTGCCCTCAGAACCAGTGCATTTAGCCCTCCCGATACTGCTGCATCAAACATGATGCAGTCCATTAGAGCACAGTGAGGAGTTATTTCCTCTTTGCCACCCCTCTTCTTCTTTTCAACAACGACACCTGTGTGCATATGGCATAGATCTTTGTACTGGTCCCAGACTGCATTTTCATACTTTCTAGAATCAGTCTTGCTGAGAGCGATGTCAATCAACTTGATGTCCTTCCTCCCTTGTGATTCAAG |
| cladeIV-NP-T11 | MG812650.1 | TAATACGACTCACTATAGGTTACAGGACGACCTTGGGTGATGATGTCCTAAACACCATGTCTCTGGGCAAAACTGCTCTTAAAACCGGTGCATTAAGCCCTCCTGACACTGCTGCATCGAACATGATACAATCCATCAATGCGCAATGAGGGGTTATTTCTTCCTTGCCACCCTTCTTCTTCTTTTCAACAACAACACCTGTGTGCATGCGGCACAAGTCTTTGTATTGATCCCACACTGCATTCTCATATTTTCTAGATTCAGTTTTACTGAGGGCAATGTCAATCAATTTTATGTCCTTTCTGCCTTGTGAATCAAG |
| cladeIV-NP-T12 | MG812657.1 | TAATACGACTCACTATAGGTTACAGGACGACTTTGGGTGTTGATGTCCTGAACACCATATCCCTGGGTAAGACTGCCCTCAGAACCGATGCATTTAACCCTCCTGACACTGCCGCATCAAACATGATGCAATCCATCAATGCACAATGGGGAGTTATCTCTTCTTTGCCACCTCTCTTCTTCTTCTCAACAACAACACCTGTGTGCATGCGGCACAAGTCTTTGTACTGATCCCATACTGCATTCTCATATTTCCTAGATTCAGCCTTGCTGAGAGCAATGTCAATCAGCTTTATATCCTTCCTACCTTGTGAATCAAG |
| cladeIV-NP-T13 | MG812670.1 | TAATACGACTCACTATAGGTTACAGGACGACTTTGGGTGTTGATGTTCTAAACACCATGTCCCTGGGCAAGACTGCCCTTAGAATCGATGCATTTAACCCTCCTGATACTGCTGCGTCAAACATGATGCAATCCATCAATGCGCAATGGGGAGTTATCTCTTCCTTGCCACCTCTTTTCTTCTTCTCAACAACAACACCTGTGTGCATACGGCACAAATCTTTATATTGATCCCATACTGCATTCTCATATCTTCTAGACTCAACCTTGCTGAGAGCAATATCAATCAACTTTATATCCTTCCTACCTTGTGAATCAAG |
| MPXV-CIIb | Consensus | GAAATTAATACGACTCACTATAGGGAGATTTTGTTATTGTAGTATGATAATATCAAAAAGATGGATATAAAGAATTTACTGACTACATGTACTATTTTACATTACTACATTGGCTACGGCATATATACCTATTTCGTCACTTCCACACGCTCCGGTAAACGGGTGTCATGTGACGAGGGAGAATCTTGATAAGAGGCATAATCAATGTTGTAATCCGATGTCCACCTGGAGAATTTGCCAAGGTCAGATGTAGAGTTGGTAGTGATAACACAAAATGTGAACACTGCCCACCTCATACATATACCGCAATCCCCAATTATTCTAATAGATGTCATCAATGTAGAAAATGCCCAACAGGATCATTTGATAAGGTAAAGTGTACCGGAACACAGAACAAATGTTCGTGTCATCCTGGTTGGTATACGCTACTGATTCTTCACAGACTGAAGATTGTCGAGATTTGTGTACCAAAAAAGGAGATGTCCATGCGGATACTTTGGTGGAATAGATGAAGGAAATCCTATT |
| flaB-001 | Consensus | TGCTAATCTTAGCAAAACTCAAGAAAAACTTTCTAGTGGGCATAGAATTAATCGTGCATCTGATGATGCTGCTGGTATGGGTGTTGCTGGGAAAATTAACGCTCAAATTAGAGGGTTATCCCAAGCTTCAAGAAATACTTCAAAGGCAATAAATTTTATTCAAACAACAGAAGGAAATTTGGATGAAGTAGAGAAAGTGTTGGTGAGAATGAAAGAGCTTGCTGTTCAATCTGGTAATGGTACATATTCAGATGCAGACAGAGGTTCTATTCAGATTGAAGTTGAGCAACTTACAGATGA |
| flaB-002 | JX292917.1 | TGCTAATCTTAGCAAAACTCAAGAAAAACTTTCTAGTGGGCATAGAATTAATCGTGCATCTGATGATGCTGCTGGTATGGGTGTTGCTGGGAAAATTAACGCTCAAATTAGAGGGTTATCTCAAGCTTCAAGAAATACTTCAAAGGCAATAAATTTTATTCAAACAACAGAAGGAAATTTGGATGAAGTAGAGAAAGTGTTGGTGAGAATGAAAGAGCTTGCTGTTCAATCTGGTAATGGTACATATTCAGATGCAGACAGAGGTTCTATTCAGATTGAAGTTGAGCAACTTACAGATGA |
| flaB-003 | GU357611.1 | TGCTAATCTTAGCAAAACTCAAGAGAAACTTTCTAGTGGGCATAGAATTAATCGTGCATCTGATGATGCTGCTGGTATGGGTGTTGCTGGAAAAATTAATGCTCAAATTAGAGGATTATCCCAAGCTTCAAGAAATACTTCAAAGGCGATAAATTTTATTCAAACAACAGAAGGAAATTTGGATGAAGTAGAAAAAGTGTTGGTAAGAATGAAAGAGCTTGCTGTTCAATCTGGTAATGGTACATATTCAGATGCAGACAGAGGTTCTATTCAGATTGAAATTGAGCAACTTACAGATGA |
| flaB-004 | GU357614.1 | TGCTAATCTTAGCAAAACTCAAGAGAAACTTTCTAGTGGGCATAGAATTAATCGTGCATCTGATGATGCTGCTGGTATGGGTGTTGCTGGGAAAATTAATGCTCAAATTAGAGGATTATCCCAAGCTTCAAGAAATACTTCAAAGGCGATAAATTTTATTCAAACAACAGAAGGAAATTTGGATGAAGTAGAGAAAGTGTTGGTAAGAATGAAAGAGCTTGCTGTTCAATCTGGTAATGGTACATATTCAGATGCAGACAGAGGTTCTATTCAGATTGAAATTGAGCAACTTACAGATGA |
| flaB-006 | AY934619.1 | TGCTAATCTTAGAAAAACTCAAGAAAAACTTTCTAGTGGGCATAGAATTAATCGTGCATCTGATGATGCTGCTGGAATGGGTGTTGCAGGAAAGATTAATGCTCAAATTAGAGGATTATCTCAGGCTTCTAGAAATACTTCAAAGGCTATAAATTTTATTCAAACAACAGAAGGGAATTTAAATGAAGTAGAGAAAGTATTAGTAAGAATGAAAGAACTTGCTGTTCAGTCTGGTAATGGTACATATTCAGATGCAGACAGAGGTTCTATTCAAATTGAAATTGAGCAACTTACAGATGA |

#### Extended Table 8

| **Name** | **Sequence** |
|---|---|
| LMLv1-T00 | TAATACGACTCACTATAGTTGCAATGGCTGGCGGTAATATTGTTCTGGATATTACCAGCAAGGCCGATAGTTTGAGTTCTTCTACTCAGGCAAGTGATGTTATTACTAATCAAAGAAGTATTGCTACAACGGTTAATTTGCGTGATGGACAGACTCTTTTACTCGGTGGCCTCACTGATTATAAAAACACTTCTCAGGATTCTGGCGTACCGTTCCTGTCTAAAATCCCTTTAATCGGCCTCCTGTTTAGCTCCCGCTCTGATTCTAACGAGGAAAGCACGTTATACGTGCTCGTCAAAGCAACCATAGTCTGTGAATGGAAGACCTTTGTTCTTAAAGAGTGAGTTAGCGGTTCCCTATTGAGTAGTAAACATCGGCCGCTTTCTTATATTGCTCAAGCTCACCTCAATTGAACATGTCTAGCATGTTTGCTGAGTTCGGAGCCCTTGGTACGACGTGCAGTTGACAATGCATCTAGAGTAGCCTCCACATGGCAGTGAGATATGTATAATTAAACATGGATTTGTAATGATTTCCGAGTGGCAGGTGGCCAATCACCCATCAGGGTTTGCTCCACCATACATGGGTATACGACAAATGGAAGGGGGATTTTAGCAATGCCACAATTGTCATGTATTGTAACCATGTATTAGGAAAAGTGGGAGAACAAGATACCATAAAACCAACAGAGAGAGGAAGAATTGCGCTACAGACTACCAGATAAGTAGTCAAAAATACATACTCGATCTTACATGGTCAAAATTATTGAATAGTACTTAATGAAATAAATGCCACCTCATGTACCACCTGATGAGCGGTTAAGTGTAAACAAACAGGTTTCTTTACAATCAGTTTGATCCAGTATAAACCAGTTGAATACAAGGATAAAAATCCAAGGCTGCTACGCCGGGATAAGGAAATGGCTGTAAACCAGTATGACTCGAAGCAGCATTAAGGAAACGCGTCCAAACCTAGGGAATTAGCGTTATCATGCAAACCAATACTGCGATAGCCAATAGCCCAATGATGGGAACTAGGATGGAATGTCAAGTCACTTAGTCCCAAACACCCCATGAGGTGTTACATTAGTTAAGACAGTTAAGGCCGCTGCAGGAGCAATGACTACTGCTGGTCCAACCAGCGCAATTGAGGCCTTTACCAATTGCTGCAAGGCCCTTGTCAGAGTTATGTCATTTTAATACAGTGTTCTCGCAGGCAAAATTCAAGCTTAAGAAGAATATTCTTGCAAAAGACACAGTAACGGAACGAGTTTGCGGCCTGGCTAAATAATTCTGTCCAGTGAGACACAAAAACATTTAGACTGGCACCAACTCTTGCAGATTGGCGGGTGGGTGGCACGTCCGCCCTATGCGAGTACAACTGCGCTACTTCATCAAATTCTGAGACAGTAGAAATCCGGGATCCATGTAACGCATCCCAACCGAGCCCCTTTTTATCCGGGCTCTACACGTGTACTCACGTTGCAAGTGATTCAAGTTCAGTTGCCACTCCATAGGCTCCGGTGCCTAGGGGTAAATCCCAAGGATGTTTTGTCCTTCCCCCACAAACTAGAGGAGGGACATGGGCTACGGTCAAGAGCTCGAACCCTAAGAGGTAACAGGGCCCCATGAGAGTGAAAATTATGCTCCTTCGCCCGGGCAAACATGAGGACAAGTGCCTTGTCTGGGTGTAACCACCGACTGAGGGTGCTTGTATAAACTGTTTGTCAAAAAGTAATGTATGTCGGGGGCAATAGTAGGCTTTGGCAGCAGTAGAGTGTACCTTCATTAATGCCATCAAGCCCTGCCCAAAAGCACACGATATTGGCAGAGTTCGCCATCTGCACATC |

| | |
|---|---|
| | TCAAGTTTAGGGATTCGTACATGGTTAAGCGACCTCGCGGAATGAGGTATAAGCCAATCCAAGATAGACTGGAGTGGCCCCGCCAGTAGTAGGGCGTGTGTGTTAAACTGTGAC<br>GCAGTGATTCCCACTGGATATGGGCGCCGGTTCTCAATAGTGCAAGGCAATCATGCGTACCTCGCGTTTTGCTTGAAGCATCAGACCACACTCACATGAGTACATTTATTCGTTT<br>CATGCATGCTCCTATTTACCTTTTGGAACTAAGCTATGCATTGTTGTGACTGCAAACCTTGCAAAGATCATGGAGGAGCACCCTACACGGTTTTCATAAAGATGACAAGCAATCGA<br>CCCCACCTAGGTTACGCTCCCGCATGGGAAGTAATGAAAGCGGTATTCAAGCACCAACAAGAACACTCCGTCTTCCCGAGGACTTATATTAGGAAACATATTGCAATAAAGTAAAT<br>TAAGGACTCGGAATTATGGCATTCAGAAAACCAGACACGACCAGTCATCAGCCCATTCACCGTTGTCCAGAATCTGCACCCGTAGATGGTTTAGTTCAACCGAGCTAGATTTCTA<br>CGTGGTGGAAACAGACCCTTCAAGGGATAGTCGCCTCAATGTCTGAAAGGAAAAGGGATAGGTGTCCTCTGGTGACAGTAGATATGGATAGCATCAAACCAACTCTGGAAACATA<br>ACAGAACACCAAAACATGGAGGTCTGAGACCTTGCAGACTGTGCCAGCAATTAATCAAAAACTGATTAACTTCAAGGAGAACTGGCCAGCAAGATGCTTGAGCCCTCAAGCCGAG<br>GATTGAATTGTGGAATAGATAGTGTAGGGTTCAGAGACATATTACACTAAAAAGTCGCAAACGAGCGGGCTATGAGCCGAATGACTTGGACATACTTGTGTTGTGTTGATGATCC<br>CCAATGCATGACAGTTTGGACTCCACAGGTATAGTGCGCAGACCCGACCGCATCAATAACTTCTGGAATGAGACACGTGTGAGGTGTGTATCCTAGACTATCACCTATGGAATTT<br>GCGATGCTTGGCACAATCTGTGAAAAAGAACATTGAACCCTGGCGTCGTTATGCGTTGTCAGGGGAGTGCCAGAAAACGCATGTGGTTGATACCAGGACACAGAGTTTCCGCGA<br>AGGCCACTGGCTCACTGATTTACCACACCATACATGTGGAACTGCAGCAATGAGGACGCGAGGTTGCACGCTAAAAATCCAGTGAACCCAGTTCTGGTTCTCATGTGCGAATAG<br>GGCATTGTAGTGAGGCTTATTATGCAAATTGGCATTGTTGTATGGGGGATCTGGAATTAAATTAGAAGTAATTAAGACTCTGTGGGTGTCTTGTTTACTGATCCCTAGGTTAGTTAA<br>CAGACACCTCCAGTAATTGAGAAAAATGCCCCAAAATACAACTTGCAAAATGTCATATGCAATCACCGGACCGACACCAAATGATGAATTAATGATATATTGGAATGTCTAATCTTA<br>CTAACAAGGACTGCCAGATGTTGGGGCATGTTTTCTTTTGTTGAAAAAAGGAATCGAAGTCCAGAGCTTCGACTTTCATACAATACAGCATCCAGTCAGTGGAACGAACATAGCGA<br>TGTAATCGGTTGTGTGTTTGGTTCTACACACCGGTAGAGGATCCATCCATGACGTGCGGAACATAATTGGGAGTGGCCAAACCCTCTACCACCAATTAGACGGGTACCAAAATCC<br>CAGATTGATGTGCCGGGGTCATCACTGGCTTACAAGGTCTGAAGAGGTGTCTTTATCCACTGGGGACACATGAGGAATCAGTACAGGGCCGCAATCGCAAAGTTCTGGAAATAC<br>AACCAGGGACGGACATTCACTGATCTAGAACCAGCTTGAGAGCGGCGATTATAGTTGGGAACCAGCTGAACGACACCCATCATTCAAATGTTTGTACGTCCGCGGTTCCCATAG<br>GG |
| LMLv1-T01 | TAATACGACTCACTATAGTTGCAATGGCTGGCGGTAATATTGTTCTGGATATTACCAGCAAGGCCGATAGTTTGAGTTCTTCTACTCAGGCAAGTGATGTTATTACTAATCAAAGAA<br>GTATTGCTACAACGGTTAATTTGCGTGATGGACAGACTCTTTTACTCGGTGGCCTCACTGATTATAAAAACACTTCTCAGGATTCTGGCGTACCGTTCCTGTCTAAAATCCCTTTAA<br>TCGGCCTCCTGTTTAGCTCCCGCTCTGATTCTAACGAGGAAAGCACGTTATACGTGCTCGTCAAAGCAACCATAGTCTGTGAATGGAAGACCTTTGTTCTTAAAGAGTGAGTTAGC<br>GGTTCCCTATTGAGTAGTAAACATCGGCCGCTTTCTTATATTGCTCAAGCTCACCTCGATTGAACATGTCTAGCATGTTTGCTGAGTTCGGAGCCCTTGGTACGACGTGCAGTTGA<br>CAATGCATCTAGAGTACCCTCTCCATGGCAGTGAGATATGTATGATTAAACATGGATTTGTAATGATTTCCGAGTGGCAGGTGGCCAATCACCCATCAGGGTTTGCTCCACCATAC<br>ATGGGTATACGACAAATGGAAGGGGGATTTTAGCAATGCCACAATTGTCATGTATTGTAACCATGTATTAGGAAAAGTGGGAGAACAAGATACCATAAAACCAACAGAGAGCGGA<br>AGAATTTCGCTACAGACTACCAGATAAGTAGTCAAAAATACATACTCGATCTTACGTGGTCAAAATTATTGAATAGTACTGAATGAAATAAATGCCACCTCATGTACCACCTGATGA<br>GCGGTTAAGAGTAAACAAACAGGTTTCTTTACAATCAGTTTGATCCAGTATAAACCAGTTGAATACAAGGATAAAAATCCAAGGCTGCTACGCCGGGATAAGGAAATGGCTGTAAA<br>CCAGTATGACTCGAAGCAGCATTAAGGAAACGCGTCCAAACCTAGGGAATTAGCGTTATCATGCAAACCAATACTGCGATAGCCAATAGCCTAATGATGGGAACTAGGATGGAAT<br>GTCAAGTCACTTAGTCCCAAACACCCCATGAGGTGTTACATTAGTTAAGACAGTTAAGGCCGCTGCAGGAGCAATGACTACTGCTGGTCCAACCAGCGCAATTGAGGCCTTTACC<br>AATTGCTGCACGGCCCTTCTCAGAGTTATGTCATTTTAATACAGTGTTCTCGCACGCAAAATTCCAGCTTAAGAAGAATATTCTTGCAAAAGACACAGTAACGGAACGAGTTTGCG<br>GCCTGGCTAAATAATTCTGTCCAGTGAGACACAAAAACATTTAGACTGGCACCAACTCTTGCAGATTGGCGGGTGGGTGGCACGTCCGCCCTATGCGAGTACAACTGCGCTACT<br>TCATCAAATTCTGAGACAGTAGAAATCCGGGATCCATGTAACGCATCCCAAGCGAGCCCCTTTTTATACGGGCTCTACACGTGTACTCACGTTGCAAGTGATTCAAGTTCAGTTGC<br>CACTCCATAGGCTCCGGTGCCTAGGGGTAAATCCCAAGGATGTTTTGTCCTTCCCCCACAAACTAGAGGAGGGACATGGGCTACGGTCAAGAGCTCAAACCCTAAGAGGTAACA<br>GGGCCCCATGTGAGTGAAAATTATGCTCCTTCGCCCGGGCAAACATGAGGACAAGTGCCTTGTCTGGGCGTAACCACCGACTGAGGGTGCTTGTATAAACTGTTTGTCAAAAAG<br>TAATGTATGTCGGGGGCAATAGTAGGCTTTGGCAGCAGGAGAGTGTACCTTCATTAACGCCATCAAGCCCTGCCCAAAAGCACACGATATTGGCAGAGTTCGCCATCTGCACAT<br>CTCAAGTTTAGGGATTCGTACATGGTTAAGCGACCTCGCGGAATGAGGTATAAGCAAATCCAAGATAGACTGGACTGGCCCCGCCAGTAGTAGGGCGTGTGTGTTAAACTGTGA<br>CGCAGTGATTCCCACTGGATATGGGCGCCGGTTCTCAATAGTGCAAGGCAATCCTGCGTACCTCGCGTTTTGCTTGAAGCATCAGACCACACTCACATGAGTACATTTATTCGTT<br>TCATGCATGCTCCTATTAACCTTTTGGAACTAAGCTATGCATTGTTGTGACTGCAAACCTTGGAAAGATCATGGAGGAGCACCCTACACGGTTTTCATAAAGATGACAAGCAATCG<br>ACCCCACCTAGGTTACGCTACCGCATGGGAAGTAATGAAAGCGGTATTCAAGCACCAACAAGAACACTCCGTCTTACCGAGGACTTATATTAGGAAACGTATTGCAATAAAGTAA<br>ATTAAGGACTCGGAATTATGGCATTCAGAAAACCAGACACGACCAGTCATCAGCCCATTCACCGTTGTCCAGAATCTGCACCCGTAGATGGTTTAGTTCAACGGAGCTAGATTTCT<br>ACGTGGTGGAAACAGACCCTTCAAGGGATAGTCGCCTCAATGTCTGAAAGGAAAAGGGATAGGTGTCCTCTGGTGACAGTAGATATGGATAGCATCAACCCAACTCTGGAAACA<br>TAACAGAACACCAAAACACGGAGGTCTGAGACCTTGCAGACTGTGCCAGCAATTAATCAATAACTGATTAACTTCAAGGAGAACTGGCCAGCAAGATGCTTGAGCCCTCAAGCCG<br>AGGATTGAATTGTGGAATAGATAGTGTAGGGTTCCGAGACATATTACACTAAAAAGTCGCAAACGAGCGGGCTATGAGCCGAATGACTTGGACATACTTGTGTTGTGTTGGTGAT<br>CCCCAATGCATGACAGTTTGGACTCCACAGGTATAGTGCGCAGACCCGACCGCATCAATAACTTCTGGAATGAGACACGTGTGAGGTGTGTATCCTAGACTATCACCTATGGAAA<br>TTGCGATGCTTGGCACAATCTGTGAAAAAGAACATTGAACCCTGGCGTCGTTATGCGTTGTCAGGGGAGTGCCAGAAAACGCATGTGGTTGCTACCAGCACACAGAGTTTCCGC<br>GAAGGCCACTGGCTCACTGATTTACCACACCATACATGTGGAACTGCAGTAATGAGGACGCGAGGTTGCACGCTAAAAATCCAGTGAACCCAGTTCTGGTTCTCATGTGCGAATA<br>GGGCATTGTAGTGAGGCTTATTATGCAAATTGGCATTGTTGTATGGGGGATCTGGAATTAAATTAGAAGTAATTAAGACTCTGTGGGTGTCTTGTTTACTGATCCCTAGGTTAGTTA<br>ACAGACACCTCCAGGAATTGAGCAAAATGCCCCAAAATACAACTTGCAAAATGTCATATGCAATCACCGGACCGACACCAAATGATGAATTAATGATATATTGGAATGTCTAATCTT<br>ACTAACAAGGACTGCCAGATGTTGGGGCATGTTTTCTTTTGTTGAAAATAGGAATCGAAGTCGAGAGCTTCGACTTTCTTACAATACAGCATCCAGTCAGTGGAACGAACATAGCG<br>ATGTAATCGGTTGTGTGTTTGGTTCTACACACCGGTAGAGGATCCATCCATGACGTGCGGAACATAATTGGGAGTGGCCAAACCCTCTTCCACCAATTAGACGGGTACCAAAATC<br>CCAGATTGATGTGCCGGGGTCATCACTGGCTTACAAGGTCTGAAGAGGTGTCTTTATCCACTGGGGACACATGAGGAATCAGTACAGGGCCGCAATCGCAAAGTTCTGGAAATA<br>CAACCAGGCACGGACATTCACTGATCTAGAAGCAGCTTGAGAGCGGCGATTATAGTTGGGAAGCAGCTGAACGACACCCATCATTCAAATGTTTCTACGTCCGCGGTTCCCATA<br>GGG |
| LMLv1-T02 | TAATACGACTCACTATAGTTGCAATGGCTGGCGGTAATATTGTTCTGGATATTACCAGCAAGGCCGATAGTTTGAGTTCTTCTACTCAGGCAAGTGATGTTATTACTAATCAAAGAA<br>GTATTGCTACAACGGTTAATTTGCGTGATGGACAGACTCTTTTACTCGGTGGCCTCACTGATTATAAAAACACTTCTCAGGATTCTGGCGTACCGTTCCTGTCTAAAATCCCTTTAA<br>TCGGCCTCCTGTTTAGCTCCCGCTCTGATTCTAACGAGGAAAGCACGTTATACGTGCTCGTCAAAGCAACCATAGTCTGTGAATGGAAGACCTTTGTTCTTAAAGAGTGTGTTAGC<br>GGTTCCCTATTGAGTAGTAACCATCGGCCGCTTTCTTTTATTGCTCAAGCTCACCTCAATTGAACATGTCTAGCATGTTTGCTGAGTTCGGAGCCCTTGGTACGACGTGCAGTTGA<br>CAATGCATCTAGAGTAGCCTCCACATGGCAGTGAGATATGTATAATTAAACATGGATTTGTAATGATTTCCGAGTGGCAGGTGGCCAATCACCCATCAGGGTTTGCTCCACCATAC<br>ATGGGTATACGACAATTGGAAGGGGGATTTTAGCAATGCCACAATTGTCATGTATTGTAATCATGTATTAGGAAAAGTGGGAGAACAAGATTCCATAAAACCAACAGAGAGAGGAA<br>GAATTGCGCTACAGACTACCAGATAAGTAGTCAAAAATACATACTCGATCTTACATGGTCAAAATTATTGAATAGTACTTAATGAAATAAATGCCACCCCATGTACCACCTGATGAG<br>CGGTTAAGTGTAAACAAACAGGTTTCTTTACAATCAGTTTGATCCAGTATAAACCAGTTGAATACAAGGATAAAAATCCAAGGCTGCTACGCCGGGATAAGGAAATGGCTGTAAAC<br>CAGTATGACTCGAAGCAGCATTAAGGAAACGCGTCCAAACCTGGGGAATTAGCGTTATCATTCAAACCAATACTGCCATAGCCAATAGCCTAATGATGGGAACTAGGATGGAATG<br>TCAAGTCACTTAGTCCCAAACACCCCATGAGGTGTTACATTAGTTAAGACAGTTAAGGCCGCTGCAGGAGCAATGACTACTGCTGGTCCAACCAGCGCAATTGAGGCCTTTACCA<br>ATTGCTGCAAGGCCCTTGTCAGAGTTATGTCATTTTAATACAGTGTTCTCGCAGGCAAAATTCAAGCTTAAGAAGAATATTCTTGCAAAAGACCCAGTTACGGAACGAGTTTGCGG<br>CCTGGCTAAATAATTCTGTCCTGTGGGACACAAAAACATTTAGACTGGCACCAACTCTTGCAGATTGGCGGGTGGGTGGCACGTCCGCCCTATGCGAGTACAACTGCGCTACTT<br>CATCAAATTCTGAGACAGTAGGAATCCGGGATCAATGTAACGCATCCCAACCGAGCCCCTTGTTATCCGGGCTCTACACGTGCACTCACGTTGCAAGTGATTCAAGTTCAGTTGC<br>CACTCCATAGGCTCCGGTGCCTAGGGGTAAATCCCAAGGATGTTTTGTCCTTCCCCCACAAACTAGAGGAGGGACATGGGCTACGGTCAAGAGCTCGAACCCTAAGAGGTAACA<br>GGGCCCCATGAGAATGAAAATTATGCTCCTTCGCCCGGGCAAACATGAGGACAAGTGCCTTGTCTGGGTGTAACCACCGACTGAGGGTGCTTGTATAAACTGTTTGTCAAAAAGT<br>AATGTATGTCGGAGGCAATAGTAGGCTTTGGCAGCAGTAGAGTGTACCTTCATTAATGCCATCAAGCCCTGCCCAAAAGCACACGATATTGGCAGAGTTCGCCATCTGCACATCT<br>CAAGTTTAGGGATTCGTACATGGTTATGCGACCTCGCGGAATGCGGTATAAGCCAATCCAAGTTAGACTGGAGTGGCCCCGCCAGTAGTAGGGCGTGTGTGTTAAACTGTGACG<br>CAGTGATTCCCACTGGATATGGGCGCCGGTTCTCAATAGTGCAAGGCAATCTTGCGTACCTCGCGTTTTGCTTGAAGCATCAGACCACACTCACATGAGTACATTTATTCGTTTCA<br>TGCATGCTCCTATTTACCTTTTGGAACTAAGCTATGCATTGTTGTGACTGCAAACCTTGCAAAGGTCATGGAGGAGCACCCTACACGGTTTTCATAAAGCTGACAAGCAATCGCCC<br>CCACCTAGGTTACGCTCCCGCATGGGAAGTAATGAATGCGGTATTCAAGCACCAACAAGAACACTCCGTCTTCCCGAGGACTTATATTAGGAAACATATTGCAATAAAGTAAATTA<br>AGGACTCGGAATTATGGCATTCAGAAAACCAGACACGACCAGTCATCAGCACATTCACCGTTGTCCAGAATCTGCACCCGTAGATGGTTTAGTTCAACCGAGCTAGATTTCTACG<br>TGGTGGAAACAGACCCTTCAAGGGATAGTCGCCTCAATGTCTGAAAGGAAAAGGGATAGGTGTCCTCTGGTGACAGTAGATATGGATAGCATCAAACCAACTCCGGAAACATAAC<br>AGAACACCAAAACATGGAGGTCTGAGACCTTGCAGACTGTGCCAGCAATTAATCAAAAACTGATTAACTTCATGGAGAACTGGCCAGCAAGATGCTTGAGCCCTCAAGCCGAGGA<br>TTGAATTGTGGAATAGAAAGTGTAGGGTTCAGAGACATATTAAACCAAAAAGTCGCAAACGAGCGGGCTATGAGCCGAATGACTTGGACATACTTGTGTTGTGTTGATGATCCCC<br>AATGCATGACAGTTTGGACTCCACAGGTATAGTGCGCAGAGCCGACCGCATCAATAACTTCTGGAATGAGACACGTGTGAGGTGTGTATCCTAGACTATCACCTATGGAATTTGC<br>GATGCTTGGCACAATCTGTGAAAAAGAACATTGAACCCTGGCGTCGTTATGCGTTGTCAGGAGAGTGCCAGAAAACGCATGTGGTTGATACCAGGACACAAAGTTTCCGCGAAG<br>GCCCCTGGCTCACTGATTTACCACTCCATACATGTGGAACTGCAGCAATGAGGACGCGAGGTTGCACGCTAAAAATCCAGTGAACCCAGTTCTGGTTCTCATGTGCGAATAGGG<br>CATTGCAGTGAGGCTTATTATGCAAATTGGCATTGTTGTATGGGGGATCTGGAATTAAATTAGAAGTAATTAAGACTCTGTGGTTGTCTTGTTTACTGATCCCTAGGTTAGTTAACA<br>GACACCTCCAGTAATTGAGAAAAATGCCCCAAAGTACAACTTGCAAAATGTCATATGCAATCACCGGACCGACACCAAATGATGAATTAATGATATATTGGAATGTCGAATCTTACT<br>AACAAGGACTGCCAGATGTTGGGGCATGTTTTCTTTTGTTGAAAAAAGGAATCGAAGTCCAGAGCTTCGACTTTCATACAATACAGCATCCAGACAGTGGAACGAACATAGCGAT<br>GTATTCGGTTGTGTGTTTGGTTCTACACACCGGTAGAGGATCCATCCATGACGTGCGGAACATAATTGGGAGTGGCCAAAACCTCTACCACCAATTAGACGGGTACCAAAATCCC<br>AGATTGATGTGCCGGGGTCATCACTGGCTTACAAGGTCTGAAGAGGTGCCTTTATCCACTGGGGACCCATGAGGAATCAGTACAGGGCCGCAATCGCAAAGTTCTGGAAATACA<br>ACCAGGGACGGACATTCACTGATCTAGAACCAGCTTGAGAGCGACGATTATAGTTGGGAACCAGCTGAACGACACCCATCATTCAAATGTTTGTACGTCCGCGGTTCCCATAGG<br>G |
| LMLv1-T03 | TAATACGACTCACTATAGTTGCAATGGCTGGCGGTAATATTGTTCTGGATATTACCAGCAAGGCCGATAGTTTGAGTTCTTCTACTCAGGCAAGTGATGTTATTACTAATCAAAGAA<br>GTATTGCTACAACGGTTAATTTGCGTGATGGACAGACTCTTTTACTCGGTGGCCTCACTGATTATAAAAACACTTCTCAGGATTCTGGCGTACCGTTCCTGTCTAAAATCCCTTTAA<br>TCGGCCTCCTGTTTAGCTCCCGCTCTGATTCTAACGAGGAAAGCACGTTATACGTGCTCGTCAAAGCAACCATAGTCTGTGAATGGAACACCTTTGTTCTTAAAGAGTGAGTTAGC<br>GGTTCCCTATTGAGTAGTAAACATCGGCCGCTTTCTTATATTGCTCAAGCTCACCTCAATTGAACATGTCTAGCATGTTTGCTGAGTTCGGAGCCCTTGGTACGACGTGCAGTTGA<br>CAATGCATCTAGAGTAGCCTCCACATGGCAGTGAGATATGTATAATTAAACATGGATTTGTAATGATTTCTGAGTGGCGGGTGGCCAATCACCCATTAGGGTTTGCGCCACCATAC<br>ATGGGTATACGACAAATGGAAGGGGGATTTTAGCAATGCCACAATTGTCATGTATTGTAACCATGTATTAGGAAAAGTGGGAGAACAAGAAACCATAAAACCAACAGAGAGAGGA<br>AGAATTGCGCTACAGACTACCAGATAAGTAGTCAAAAATACATACTCGATCTTACATGGTCAAAATTATTGAATAGTACTTAATGAAATAAATGCCACCTCATGTACCACCTGATGA<br>GCGGTTAAGTGTAAACAAACAGGTTTGTTTACAATCAGTTTGATCCGGTATAAACCAGTTGAATACAAGGATAAAAATCCAACGCTGCTACGCCGGGATAAGGAAATGGCTGTAAA<br>CCAGTATGGCTCGAAGCAGCATTAAGGAAACGCGTCCAAACCTAGGGAATTAGCGTTATCATGCAAACCAATACTGCGATAGCCAATAGCCCAATGATGGGAACTAGGATGGAAT<br>GTCAAGTCACTTAGTCCCAAACACCCCATGAGGTGTTACATTAGTTAAGACAGTTAAGGCCGCTGCAGGAGCCATGACTACTCCTGGTCCAACCAGCGCAATTGAGGCCTTTACC<br>AATTGCTGCAAGGCCCTTGTCATAGTTATGTCATTTTAATACAGTGTTCTCGCAGGCAAAATTCAAGCTTAATAAGAATATTCTTACAAAAGACACAGTAACGGAACGAGTTTGCGG<br>CCTGGCTAAATAATTCTGTCCAGTGAGACACAAAAACATTTAGACTGGCACCAACTCTTGCAGATTGGCGGGTGGGTGGCACGTCCGCCCCATGCGAGTACAACTGCGCTACTT<br>CATCAAATTCTGAGACAGTAGAAATCCGGGATCAATGTAACGCATCCCAACCGAGCCCCTTTTTATCCGGGCTCTACACGTGTAATCACGTTGCAAGTGATTCAAGTTCAGTTGCC<br>ACTCCATAGGCTCCGGTGCCTAGGGGTAAATTCCAAGGATGTTTTGTCCTTCCCCCACAAACTAGAAGAGGGACATGGGCTACGGTCAAGAGCTCGAACCCTAAGAGGTAACAG<br>GGCCCCATGAGAGTGAAAATTATGCTCCTTCGCCCGGGCAAACATGAGGACAAGTGCCTTGTCTGGGTGTAACCACCGACTGAGGGTGCTTGTATAAACTGTTTGTCAAAAAGTA<br>ATGTATGTCGGAGGCAATAGTAGGCTTTGCCAGCAGTAGAGTGTACCTTCATTAATGCCATCAAGCCCTGCCCAAAAGCACACGATATTGTCAGAGTTCGCCATCTGCACATCTC<br>AAGTTTAGGGATTCGTACATGGTTAAGCGACCTCGCGGAATGAGGTATAAGCCAATCCAAGATAGACTCGATTGGCCCCGCCAGTAGTAGGGCGTGTGTGTTAAACTGTGACGC<br>AGTGATTCCCACTGGATATGGGCGCCGGTTCTCAATAGTGCAAGGCAATCATGCGTACCTCGCGTTTTGCTTGAAGCATCAGACCACACTCACATGAGTACATTTATTCGTTTCAT<br>GCATGCTCCTATTTACCTTTTGGAACTAAGCTATGCATTGTTGTGACTGCAAACCCTGCAAAGATCATGGAGGTGCACCCTACACGGTTTTCATAAAGATGTCAAGCAATCGACCC<br>CACCTAGGTTACGCTCCCGCATGGGAAGTAATGAAAGCGGTATTCAAGCACCAACAAGAACACTCCGTCTTCCCGAGGACTTATATTAGGAAACATATTGCAATAAACTAAATTAA<br>GGACTCGGAATTATGGCATTCAGAAAACCAGACACGGCCAGTCATCAGCCCATTCACCGTTGTCCAGAATCTGCACCCGTAGATGGTTTAGTTCAACCGAGCTAGATTTCTACGT<br>GGTGGAAACAGACCCTTCAAGGGATAGTCGCCTCAATGTCTGAAAGGAAAAGGGATAGGTGTCCTCTGGTGACAGTAGATATGGATAGCATCAAACCAACTCTGGAAACATAACA<br>GAACACCAAAAAATGGAGGTCTGAGACCTTGCAGACTGTGCCAGCAATTAATCAAAAACTGATTAACTTCAAGGAGAACTGGGCAGCAAGATGCTTGAGCCCTCAAGCCGAGGAT |

| | |
|---|---|
| | TGAATTGTGGAATAGATAGTTTAGGGTTCAGAAACATATTACACTAAAAAATCGCAAACGAGCGGGCTATGAGCCGAATGACTTGGACATACTTGTGTTGTGTCGATGATCCCCAA<br>TGCATGACAGTTTGGACTCCACAGGTATAGTGCGCAGACCCGACCGCATCAATAACTTCTGGAATGAGCCACGTGTGAGGTGTGTATCCTAGACTAGCACCTATGGAATTTGCGA<br>TGCTTGGCACAATCTGTGAAAAAGAACATTGAACCCTGGCGTCGTTATGCGTTGTCAGGGGAGTGCCAGAAAATGCATGTGGTTGATACCAGGACACAGAGTTTCCGCGAAGGC<br>CACTGGCTCACTGATTTACCACACCATACATGTGGAACTGCAGCAATGAGGACGCGAGGTTGCACGCTAAAAATCCAGAGAACCCAGTTCTGGTTCTCATGTGCGAATAGGGCAT<br>TGTAGTGAGGCTTATTATGCAAATTGGCATTGTTGTATGGGGGATCTGGAATTAAATTAGAAGTAATTAAGACTCTGGGGGTGTCTTGTTTTCTGATCCCTAGGTTAGTTAACGGA<br>CACCTCCAGGAATTGAGAAAAATGCCCCAAAATACAACTTGCAAAATGTCATATGCAATCACCGGACCGACACCAAATGATGAATTAATGATATATTGGAATGTCTAATCTTACTAA<br>CAAGGACTGCCAGATGTTGGGGCATGTTTTCTTTTGTTGAAAAAAGGAATCGAAGTCCAGAGCTTCGACCTTCATACAATACAGCATCCAGTCAGTGGAACGAACATAGCGATGT<br>AATCGGTTGTGTGTTTGGTTCTACACACCGGTAGAGGATCCATCCATGTCGTGCGGAACATAATTGGGAGTGGCCAAACCCTCTACCACCAATTAGACGGGTACCAAAATCCCAG<br>ATTGATGTCCCGGCGTCATCACTGGCTTACAAGGTCTGAAGAGGTGTCTTTATCCACTGGGGACACATGAGGAATCAGTACAAGGCCGCAATCGCAAAGTTCTGGACATACAACC<br>AGGGACGGACATTCACTGATCTAGAACCAGCTTGAGAGCGGCGATTATAGTTGGGAACCAGCTGAACGACACCCATCATTCAAATGTTTGTACGTCCGCGGTTCCCATAGGG |
| LMLv1-T04 | TAATACGACTCACTATAGTTGCAATGGCTGGCGGTAATATTGTTCTGGATATTACCAGCAAGGCCGATAGTTTGAGTTCTTCTACTCAGGCAAGTGATGTTATTACTAATCAAAGAA<br>GTATTGCTACAACGGTTAATTTGCGTGATGGACAGACTCTTTTACTCGGTGGCCTCACTGATTATAAAAACACTTCTCAGGATTCTGGCGTACCGTTCCTGTCTAAAATCCCTTTAA<br>TCGGCCTCCTGTTTAGCTCCCGCTCTGATTCTAACGAGGAAAGCACGTTATACGTGCTCGTCAAAGCAACCATAGTCTGTCAATGGAAGACCTTTGTTCTTAAACAGTGAGTTAGC<br>GGTTCCCTATTGAGTAGTAAACATCGGCCGCTTTCTTATATTGCTCAAGCTCACCTCAATTGACCACGGCTAGCATGTTTGCTGAGTTCGGAGCCTTTGGTACGACGTGCAGTTGA<br>CAATGCATCTAGAGTAGCCTCCACATGGCAGTGAGATATGTATAATTAAACATGGATTTGTAATGATTTCCGAGTGGCAGGTGGCCAATCACCCATCAGCGTTTCCTCCACCATCC<br>ATGGGTATACGACAAATGGAAGGGGGCTTTTAGCAATGCCACAATTGTCATGTATTGTAACCATGTATTAGGAAAAGTGGGAGAACAAGATACCATAAAACCAACGGAGAGAGGA<br>AGAATTGGGCTATAGACTACCAGATAAGTGGTCAAAAATACATACTCGATCTTACATGGTCAAAATTATTGAATAGTACTTAATGAAATAAATGCCACCTCATGTTCCACCTGATGA<br>GCGGTTAAGTGTAAACCAACAGGTTTCTTAACAATCAGTTTGATCCAGTATAAACCAGTATAATACAAGGATAAAAATCCAAGGCTGCTACGCCGGGATAAGGAAATGGCTGTAAA<br>CCAATATGACTCGAAGCAGCATTAAGGAAACGCGTCCAAACCTAGGGAATTAGCGTTATCATGCAAACCAATACTGCGATAGCCAATAGCCCAATGATGGGAACTAGGATGGAAT<br>GTCAAGTCACTTAGTCCCAAACAGCCCATGAGGTGTTACATTAGTTAAGACAGTTAAGGCCGCTGCAGGAGCAAGAACTACTGCTGGTCCAACCAACGCAATTGAGGCCTTTACC<br>AATTGCTGCAAGGCCCTTGTCAGCGTTATGTCATTTTAATACAGTGTTTTGGCAGGCAAAATTCAAGCTTAAGAAGAATATTCTTGCAAAAGACACAGTAACGGAACGAGTTTGCG<br>GCCAGGCTAAATAATTCTGTCCAGTGAGACACAAAAACATTTAGACTGGCACCACCTCTTGCAGATTGGCGGGTGGGTAGCACGTCCGCCCTATGCGAGTACAACTGCGCTACT<br>TCATCAAATTCTGAGACAGTAGAAATCCGGGAGCCAAGTAACGTATCCCGAGCGAGCCCCTTTTTATCCGGGCTCTACACGGGTACTCACGTTGCCAGTGATTCAAGTTCAGTTG<br>CCACTCCATAGGCTCGGGTGCCTAGGGGTAAATCCCAAGGATGTTTTGTCCTTCCCCCACAAACTAGAGGAGGGACATGGGCTACGGTCAAGAGCTCGAACCCTAAGAGGTAAC<br>AGGGCCCCATGAGAGTGAAAATTATGCTCCTTCGCCCGGGCTAACATGAGGACAAGTGCCTTCTCTGGGTGTAACCACCGACTGAGGGTGCTTGTATAAACTGTTTGTCATAACG<br>TAATGTATGTCGGGGGCAATAGTAGGCTTTGGCAGCACTAGAGTGTACCTTCATTAATGCCATCCAGCCCTGCCCAAAAGCACACCATATTGGCAGAGTTCGCCACCTGCACATC<br>TCAAGTTTAGGGATTCGTGCCTGGTTAAGCGACCTCGCGGAATGAGGTATAAGCCAATCCAAGATAGACTGGAGTGGCCCCGCCAGTAGTAGGGCGTGTGTGTTAAACTGTGAA<br>GCAGTGATTCCCACTGGATATGGGCGCCGGTTATCAATAGTGCAAGGCAATCATGCGTACCTCGCGTTTTGCTTGAAGCATCAGACCACACTCACATGAGTACATTTATTCGTTTC<br>ATGCATGCTCCTATTTACCTTTTGGAATTAAGCTATGCATTGTTGTGACTGCAAACCTTGCAAATATCATGGAGGAGCACCCTACACGGTTTTCATAAAGATGACAAGCAATCGACC<br>CCACCTAGGTTACGCTCCCGCATGGGAAGTAATGAAAGCGGTATTCAAGCACCAACAAGAACAGTCCGTCTTCCCGAGTACTTATATTAGGAAACATATTGCAATAGAGTAAATTA<br>CGGACTCGGAATTATGGCATTCGGAAAACCAGACACGACCAGTCCTCAGCCCATTCACCATTGTCCAGAATCTGCACCCGTAGATGGTATAGTTCAACCGAGCTAGATTTCTGCG<br>TGGTGGAAACATAACCTTCAAGGGATAGTCGCCTCAATGTCTGGAAGGAAAAGGGATAGGTGTCCTGTGGTGACAGTAGTTATGGACAGCATCAAACCAACTCTGGAAACATAAC<br>AGAACACCAAAACATGGAGGTCTAAGACCTTGCAGACTGTGCCCGCAATTAATCAAAAACTGATTAACTTCAAGGAGAACTGGCCAGCAAGATGCTTGAGCCCTCAAGCCGAGGA<br>TTGAATTGTGGAATAGATAGTGTAGGGTTCAGAGACATATTACACTAAAAAGTCGCAAACGAGCGGGCTATGAGCCGAATGACTTGGACATTCTTGTGTTGTGTCGATGATCCCC<br>AATGCATGACAGTTTGGACTCCACAGGTATAGTGCGCAGACCCGACCGCATCAATAACTTCTGGAATGAGACACGTGTGAGGTGTGTATCCTAGACTATCACCCATGGAATTTGC<br>GATGCTTGGCACAATCTGTGAAAAAGAACATTGAACCCTGGCGTCGTTATGCGTTGTCCGGGGAGTGCCAGAAAACGCATGTGGTTGATACCAGGACAGAGAGTTTCCGCGACG<br>GCCACTGGCTCACTGATTTACCACACCATACACGTGGGACTGCAGCAATAAGGACGCGAGGTTGCACGCTAAAAATCCAGCGAACCCAGTTCTAGTTCTCATGTGCGAATAAGG<br>CATTGTAGTCAGGCTTATTATGCAAATTGGCATTGTTGTATGGGGGATCTGGAATTAAATTAGAAGTAATTAAGACTCTGTGGGTGTCTTGTTTAATGATCCCTAGCTTAGTTAACA<br>AACACCTCCAGCAATTGAGAAAAATGCCACAAAATACAACTTGCAAAATGTCATATGCAATCACCGGACCGACACCAAATGATGAATTAATGATATATTGGAATGTCTAATCTTACT<br>AACAAGGACTGCCCGATGTTGTGGCATGTTTTCTTTTGTTGAAAAAAGGAATCGAAGTCCAGAGCTTCGAGTTTCATACAATACAGCATCCAGTCAGTGGAACGAACATAGCGATG<br>TAATCGGTCGTGTGTTTGGTTCTACACACCGGCAGAGGATCCATCCATGACGTGCGGAACATAATTGGGAGTGGCGAAACCCTCTACCAACAACTAGACGGGTACCAAAATCCC<br>AGATTGATGTGCCGGGGTCATCACTGGCTTTCAAGGTCTGAAGAGGTGTCTTTATCCACTGGGGACACATGGGCAATCAGTACAGGGCCGCAATCGCAAAGTTCTGGAAATACA<br>ACCAGGGACGGACATTCTCTGATCTAGAACCAGCTTGAGAGCGGCGATTATAGTTGGGAACCAGCTGAACGACACCCATCATTCAAATTTTTGTACGTCCGCGGTTCCCATAGGG |
| LMLv1-T05 | TAATACGACTCACTATAGTTGCAATGGCTGGCGGTAATATTGTTCTGGATATTACCAGCAAGGCCGATAGTTTGAGTTCTTCTACTCAGGCAAGTGATGTTATTACTAATCAAAGAA<br>GTATTGCTACAACGGTTAATTTGCGTGATGGACAGACTCTTTTACTCGGTGGCCTCACTGATTATAAAAACACTTCTCAGGATTCTGGCGTACCGTTCCTGTCTAAAATCCCTTTAA<br>TCGGCCTCCTGTTTAGCTCCCGCTCTGATTCTAACGAGGAAAGCACGTTATACGTGCTCGTCAAAGCAACCATAGTCTGTGAATGGAAGACCTGTGTTCTTAAAGAGTGAGTTAG<br>CGGTTCCCTATTGAGTAGTAAACATCGGCCGCTTTCTTAGATTGCTCAAGCTCACCTCAATTGAACATGTCTAGCATGTTTGCTGAGTTCGGAACCCTTGCTACGACGTGCAGATG<br>ACAATACATCTAGAGTAGCCTCCCCATGGCAGTGAGATATGTATAATTAAACATGGATTTGTAATGATTTCCGAGTGGCAGGTGGCCAGTCACCCATCAGGGTTTGCTCCACCATA<br>AATGGGTATACGACAAATGGAAGGGGGATTTTAGCAATGCCAGAATTGTCATGTATTGTAACCATGTATTAGGAAAAGTGGGAGAACAAGATACCATAAAACCAACAGAGAGAGG<br>AAGAATTGCGCTACAGACTTCCTGATAAGTAGTCAAAAATACATTCTCGATCTTACATGGTAAAAATTATTGAATAGTACTTAACGAAATAAATGCCACCTCATGTACCACCTGATGA<br>GCGGTTAAGTGTAAAAAAACAGGTTTATTTACAATCAGTTTGCTCCAGTATAAACCAGTTGAATACAAGGATAAAAGTCCAAGGCTGGTACGCCGGGATAAGGAAATGGCTGTAAA<br>CCAGTATGACTCGAAGCAGCATTAAGGAAACGCGTCCAAACCTAGGGAATTAGCGTTATCATGCAAACCAATACTGCGATAGCCAATAGCCCAATGATGGGAACTAGGATGGAAT<br>GTCAAGTCACTTAGTCCCAAACACCCCATGAGGTGTTACATTAGTTAAGACAGTTAAGGCCACTGCAGGAGCAATGACTACTGCTGGTCCACCCAGCGCAATTGAGGCCTTTACC<br>AATTGCTGCAAGGCCCTTGTCAGAGATATGTCATTTTACTACAGTGTTCTCGGAGGCAATATTCAAGCTTAAGAAGAATATTCTTGCCAAAGACACAGTAACGGAACGAGTTTGCG<br>GCCTGGCTAAATAATTCTGTCCAGTGAGACACAAAAACATTTAGCCTGGCACAAACTCTGGCAGATTGGCGGGTGGGTGGCACGTCCGCCCTATGCGAGTACAACTGCGCTACT<br>TCATCAAAGTCTTAGACAGTAGAAATCCAGGATCCATGTAACGCATCCCAACCGAGCCCCTTTTGATCCGGGCTCTACACGCGTACTCACGTTGCAAGTGATTCAAGTTCAGTTG<br>CCACTCCATAGGCTCCGGTGCCTAGGGGTAAATCCCAAGGATGTTTTGTCCTTCCCCCACAAACAAGAGGAGGGACATGGGCTACGGTCAAGAGCTCGAACCCTAAGAGGTAAC<br>AGGGTACCATGAGATTGAAAATTCTGCTCCTTCGCCCGGGCAAACATGAGGACAAGTGCCTTGTCTGGGTGTAACCACCGACTGAGGGTGCTTGTATAAACTGTTTGTCAAAAAG<br>TAATGTATCTCGGGGGCAATAGTAGGCTTTGGCAGCAGTAGTGTGGACCTTCATTAGTGCCATCAAGCCCTGCCCAAAAGCACACGATATTGGCAGAGTTCGCCATCTGCACATC<br>TCAAGATTAGGGATTCGTACATGGTTAAGCGGCCTCGCGGAATGAGGTATAAGCCAATCCAAGATAGACTGGAGTGGCCCCGCCAGTAGTAGGGCGTGTATGTTAAACTGTGAC<br>GCAGTGATTCCCTCTGGATATGGGCGCGGGTTCTCAATAGTGCAAGGCAATCATGCGTACCTCGCTTTTTGCTTGAAGCATCAGACCACACTCACATGAGTACATTGATTCGTTT<br>CATGCATGCTCCTATTTAACTTTTGGAACTAAGCTCTGCATTGTTGTGACTGCAAACCTGGCAAAGATCATGAAGGAGCACCCTACACCGTTTTCATAAAGATGACAAGCAATCGA<br>CGCCACCTAGGTTACGCTCCCGCATGGGAAGTAATGAAAGCGGTATTCAAGCACAAACAAGAACACTCCGTCTTCCCGAGGACTTATATTAGGAAACATATTGCAATAAAGTAAAT<br>TAAGGACTCGGACTTATGGCATTCAGAAAACCAGACACGACCAGTCATCAGCCAATTCACCGTTGTCCAGAATCTGCACCCGTAGATGGTTTAGTTCAACCGAGCTAGATTTCTCT<br>GTGGTGGAAACAGACCCTTCAAGGGATAGTCGCCTCAATGTCTGAAAGGAAAAGGGATAGGTGTCCTCTGGTGACAGTAGAGATGGATAGCATCAAACCAACTCTGGAAACATA<br>ACAGAACACCAAAACATGGAGGTCTGAGACCTTTCAGACTGTCCCAGCAATTAATCAAAAACTGATTAACTGCAAGGAGAACTAGCCAGCAAGATGCTTGAGCCCTCAAGCGGAG<br>GATTGAATTGTGTAATAGATAGTGTAGGGTTCAGAGACATATTACACTAAAAAGCCGCAAACGAGCGGGCTATGAGCCGAATGACTTGGACATACTTGTGTTGTGTTGATGATCCC<br>CAATTCAAGACAGTTTGGACTCCACAGGCATAGTGCGCAGACCCGACCGCATCAATAACTTCTGGAATGAGATACGTGTGAGGTGTGTATCCTAGACTATCACCTATGGAATTTG<br>CGATGCTTGGCACAATCTGTGAAAAAGAACATTGAACCCTGGCGTCGTTATGCGTTGTCAGGGGAGTGCCAGAAAACGCATGTGGTTGATACCAGGCCACAGAGTTTCCGCACA<br>AGCCACTGGCTCACTGATTTACCACACCATACATGTGGAACTGCAGCAATGAGGACGCGAGGTTGCACGCTAAAAGTCCAGTGAACCCAGTTCTGGTTCTCATGTACGAATAGG<br>GCATTGTAGTGAGGCTTATTATGCAAATTGGCATTGTTGTATGGGGGATCTGGAAATAAATTAGCAGTAATTAAGACTCTGTGGGTGTTTTGTTTACTGATCCCTAGGTTAGTTAAC<br>AGACACCTCCAGTAATTGAGAAAAATGCCCCAAAATACAACTTGCAAAATGTCATATGCAATGACCGGACCGACACCAAAAGATGAATTAATGATATATTGGAATGTCTCATCTTAC<br>TAACAAGGACTGCCAGATGTTGGGGCATGTTTTCTTTTGTTGAAAAAAGTAATCGAAGGCCAGAGCTTCGACTTTCATACAATACCGCATCCAGTCGGTGGAACGAACATAGCGTT<br>GTAATCGGTTGTGTGTTTGGTTCCACACACCGGTAGAGGATCCATCCATGACGTGCGGAACATAATTGGCAGTGGCCAAATCCTCTACCACCAATTAGACGGGTACCAAAATCCC<br>AGATTGATGTGCCGGGGTCATCACTGGCTTACAAGGTCTGAAGAGGTGTCTTTATCCACTGGGGACACATGAGGAATCAGTACAGGGCCGCAATCGCAAAGTTCCGGAAATACA<br>ACCAGGGACGGACATTCACTGATCTAGAATCAGCTTGAGAGCGGCGATTATTGATGGGAACCAGCTGAACGACACCCATCATTCAACTGTTTGAACGTCCGCGGTTCCCATAGG<br>G |
| LMLv1-T06 | TAATACGACTCACTATAGTTGCAATGGCTGGCGGTAATATTGTTCTGGATATTACCAGCAAGGCCGATAGTTTGAGTTCTTCTACTCAGGCAAGTGATGTTATTACTAATCAAAGAA<br>GTATTGCTACAACGGTTAATTTGCGTGATGGACAGACTCTTTTACTCGGTGGCCTCACTGATTATAAAAACACTTCTCAGGATTCTGGCGTACCGTTCCTGTCTAAAATCCCTTTAA<br>TCGGCCTCCTGTTTAGCTCCCGCTCTGATTCTAACGAGGAAAGCACGTTATACGTGCTCGTCAAAGCAACCATAGTCTGTGAATGGAAGACCTTTGTTCTTAAAGAGTGAGTTAGC<br>GGTTCCCTATTGAGTAGTAAACATCGGCCGCTTTCTTATATTGCTCAAGCTCACCTCAAATGAACATGTCTAGCATGTTTGCTGAGTTCGGAGCCCTCGGTACGACGTGCAGTTGA<br>CAATGCATCTAGAGTAGCCTCCACATGGCCGTGAGATATGTATAATTAATCATGGATTTGTAATGATTTCCGAGTGGCAGGAGGCCAATCACCAATCAGGGTTTGCTCCACCATAC<br>ATGGGTATACGACAAATGGAAGGGGGATTTTAACATTGGCACAATTGTCATGTATTGTAACAATGTATTAGGAAAAGTGGCAGGACAAGATACCATAAAACCAACAGAGAGAGGA<br>AGAATTGCGCTACAGACTACCAGATAAGTAGTCAAAAATACATACTCGATCTTACATGGTCAAAATTATTGAATAGTACTTAATGAAATAAAGGCCACTTCATCTCCCACCTGATGA<br>GCGGTTAAGTGTAAAGAAACAGGTTTCTTTACTATCAGTTTGATCCAGTATAAACCAGTTGAATACAAGGATAAAAATCCAAGGCTGCTACGCCGGGATAAGGAAATGGCTGTAAA<br>CCAGTATGACTCGAAGCAGTATTAAGGAAACGCGTCCAAACCTAGGGAATTAGCGTTATCATCCAAACCAATACTGCGATAGCCTATAGCCCGATGATAGGAACTAGGATGGAAT<br>GTCAAGTCACTTAGTCCCAAACACCCCATGAGGAGTTACATTAGTTAAGACAGTTAAGGCCGCTGCAGGAGCAATGACTACTGCTGGTCCAACCAGCGCAATTGAGGCCTTTACC<br>AATTGCTGCAAGGCCCTCGTCAGAGTTATGTCATTTTAATACAGTGTTCTCGCAGGCAAAATTCAACCTTAAGAAGAATATTCTTGCAAAAGAGACAGTAACGGAACGAGTTTGCG<br>GCCTGGCTAAATAATTCTGTCCAGTGAGACACAAAGACATTTAGAGTGGCACCAACTCTTGCAGATTGGCGGGTGGGGGGCACGTCCGCCCTATGCGAGTACAACTGCGCTACT<br>TCATCAAATTCTGAGACAGTAGAAATCCGGGATCCATGTAACGCATACCGACCGAGCCCCTTTTTATCCGGGCTCTACACATGTATTCACGTTGCAAGTGATTCAAGTTCAGTTGC<br>CACCCCATAGGCTCCGGTGCCTAGGGGTAAATCCCAAGGATGTTTTGTCCTACCCCCACAAACTAGAGGAGGGACATGGGCTACAGTCAAGAGCTCGAACCCTAAGAGGTAACA<br>GGGCCCCATGAGAGTGAAAATTATGCTCTTTCGCCCGGGCAAACATAAGGACAAGTGCCTTGTCTGGGTGTAACCGCCGACTGAGGGTGCTTGTATAAACTGTTTGTCAAAAAGT<br>AATGTATGTCGGGGGCAATAGTAGGCTTTGGCAGCAGTAGAGTGTACCTTCATTAATGCCATCAAGCCCTGCCCAAAAGCACACGATAATGGCAGAGTTGGCCATCTGCACTTCT<br>CAAGTTTAGGGATTCTTACATGGTTAAGCGACCTGACGGAATGAGGTATAAGCCAATCCAAGATAGACTGGAGTGGCCCCGCGAGTAGTAGGGCGTGTGTGTTAAACAGTGACG<br>CAGTGATTCCCACTGGATATCCGCGCCGGTTCTCAATAGTGCAAGGCAATCATGCGTACCTCGCGTTTTGCTTGAAGCATCAGACCACACTCACATGAGTACATTTATTCGTTTCA<br>TGCATGCTCCTATTTACCTTTGGGAACTAAGCTGTGCATTGTTGTGACTGCACACCTTGCAAAGATCATGGAGGAGCACCCTATACGGTTTTCATAAAGAGGACAAGCAACCGAC<br>CCCACCTAGGTTACGCTCCCGCATGGGAAGTAATGAAAGCGGTATTCAAGCACCAACAAAAACACTCCGTCTTCCCTAGGACTTATATTAGGAAACATATTGCAATAAAGTAAATT<br>AAGGACTCGGAATTATGGCGTTCAAAAAACCAGACACGACCAGTCATCAGCCCATTCACCGTTGTCCAGAATCTGCACCCGTAGATGGTTTAGTTCAACCGACATAGATTTCTAC<br>GTGGTGGGAACAGACCCTTCAAGGGATAGTCGCCTCAATGTCTGAAAGGAAAAGGGATAGGTGTCCTCTGGTGTCAGAACATATGGATAGCATCAAACCAACTCTGGAAACATAA<br>CAGAACACCAAAACATGGAGGTCTGAGACCTTGCAGACTGTGCCAGCAATTAATCAAAAACTGATTAACTACAAGGCGAACTGGCCAGCAAGATGCTTGAGCCCTCAAGCCGAG<br>GATTGAATTGTGGAATAGATAGTGTAGGGTACAGAGACATATTACACTAAAAAGTCGCAAACGAGCGGGCTATGAGCCGAATGACTTGGACATACGTGTGTTGTGTTGATGATCC<br>GCAATGCATGACAGTGTGGACTCCACAGGTATAGTGCGCAGACCCGACCGCATCAATAACTTCTGGAATGAGACACGTGTGAGGTGTGTATCCTAGACTATCACCTATTGAATTT<br>GCGATGCTTGGCACAATCTGTGAAAAAGAACATTGAACCCTGGCGTCGTTATGGGTTGTCAGGGGAGTGCCAGAATACGCACGTGGTTGATACCAGGACACAGAGTTTCCGCGA<br>AGGCGACTGGCTCACTGATTTACCACACCATACATGCGGAACTGCAGCAAGGAGGACGCGAGGTTGCACGCTAAAAATCCAGTGAACCCAGTTCTGGCTCTCATGTGCGAATAG<br>GGCATTGTAGTGAGGCTTATAATGCAAATTGGCATTGTTGTATGGGGGATCTGGAATTAAATTAGAAGTAATTAAGACTCTGTGGGTGTCTTGTTTACTGATCCCTAGGTTAGTCAA<br>CAGACACCTCCAGTAATTGAGAAAAATGCACCAAAATACAACTTGCAAAATGTCATATGCAATCACCGGACCGACACCAAATGATGAATTGATGATATATTGGAATGTCTAATCTTA<br>CTAACAAGGACTGCCAGATGTTGGGGCATGGTTTCTTTTGTTGAAAAAAGGAATCGAAGTCCAGAGCTCCGACTTTCATACAAGACAGCATCAAGTCAGTGGAACTAACACAGCG<br>ATGTAATCGGTCGTGTGTTTGGTTCTACACACCGGTAGAGGATCCATCCACGACGTGCGGAACATAATTGGGAGTGGCCAAACCCTCGACCACCAATTAGACGGGTACCAAAAT<br>CCCAGATTGATGTGGCGGGGTCATCACTGGCTTACAAGGTCTGAAGAGGTGTCTTTATCCACTGGGCACTCATGAGGAATCAGTACAGGGCCGCAATCGCAAAGTTCTGGAAAT |

| | |
|---|---|
| | ACAACCACGGACGGACATTCACTGATCTAGAACCAGCTTGAGAGCGGCGATTATAGTTGGGAACCAGCTGAACGACACCCATCTTTCAAATGTTTGTGCGTCCGCGATTCCCATA<br>GGG |
| LMLv1-T07 | TAATACGACTCACTATAGTTGCAATGGCTGGCGGTAATATTGTTCTGGATATTACCAGCAAGGCCGATAGTTTGAGTTCTTCTACTCAGGCAAGTGATGTTATTACTAATCAAAGAA<br>GTATTGCTACAACGGTTAATTTGCGTGATGGACAGACTCTTTTACTCGGTGGCCTCACTGATTATAAAAACACTTCTCAGGATTCTGGCGTACCGTTCCTGTCTAAAATCCCTTTAA<br>TCGGCCTCCTGTTTAGCTCCCGCTCTGATTCTAACGAGGAAAGCACGTTATACGTGCTCGTCAAAGCAACCATATTCTGTGAATGAAAGACCTTTGTTCTTAAAGAGTGAGTTAGC<br>GGTTCCCTATTGAGTAGTACACATTGGCCTCTTTCTTATATTGCTCAAGCTCACCTCAATTGAACATGTCTAGCATGTTTGCTGAGTTCGGAGCTCTAGGTCCGACGTGCAGTTGA<br>CAATGCATTTAGAGTAGCCTCCACATGGCAGTGAGATATGTATAATTAAACATGGATTTGTAATGATTTCCGAGTGGCAGCTGGCCAATCACCCATCAGGGTCTGCTCCACCATAC<br>ATGGGTATACGACAAATGCCAGGGGGATTTTAGTAGTTCCACAATTGTCATGAATTGTAACCATGTATTAGGAAAAGTGGGAGACGAAGATACGATAAAACCAACAGAGAGAGGA<br>AGAATTGCGCGTCAGACTACCAGATAAGTAGTCAAAAATACATACTCGATCTTCCATGGTCAAAATTATTGAATAGTACTTAATGAAATAAATGCCACCTCATGTACCACCTGATAA<br>GTGGTTAAGTGTAAACAAACAGGTTTCTTTGCAATCAGTTAGATCCAGTTTAAACCGGTTGCATACAAGGATAAAAATCCAAGGCTGCTACGCTGGGTTAAGGAAATGGCTGTAAA<br>CCAGTATGACTCGAAGCAGCATTAAGGAAACGCGTCCAAACCTAGGGAATTACGGTTATCATGCAAACCAATACTGCGATAACGAATAGCCCAATGATGGGAACTAGGATGGAAT<br>GTCAAGTCAATTAGTCCCAAAAACCACATGAGATGTTACATTAGTTAAGACAGTTAAGGCCGCTGCAGGAGGAATGACTACTGCTGGTCCAACCAGCGCAATTGAGGCCTTTACC<br>AATCACTGCAAGGGCCTTGTCAGAGTTTTGTCATTTTAATACAGTGTTCTCGCAGGCAAAATTCAAGCTTAAGCAGAATATTTTTGCAAAAGACACACTAACGGAACGAGTTTGCG<br>GCCTGGCAAAATAATTCTGTCCAGTGAGACGCAAAAACATTTAGTCTGGCACCAACTCTTGCAGATTGGCGGGTGGGTGGCACGTCCGCCCTATGCGAGTACAACTGCGCTCCT<br>TCATCAAATTCTGAGACAGTAAAGATCCGACATCGATGTAACGCATCCCAACCGAGCCCCTTTTTATCCGGGCTCTTCACGTGTACTCACGTTGCAAGTGATTCAAGTTCAGTTGC<br>CACTCCATCGGCTCCGGTGCCTACGGGTAAATCCCGAAGATGTTTTGTCATTCCCCGACAAACTAGAGGAGGGACATGGGCTACAGTCAAGAGCTCGAGCCCTAAGAGGTAACA<br>GGGCCCCATGAGAGTGAAAATTATGCACCTTCGCCCGGGCAAACATGAGGACAAGTGCCTTGTCTGGGTGTAACGACCGACTGAGGGTGCTTGTATAAACTGTTTGTCAAAAAG<br>TAATGTATGTCGGGGCCAATAGTAGGCTTTGGCAGCAGTAAAGTGTACCTTCATTAATGCCAACAAGCCCTGCCCCAAAGCACACGATAGTGGCAGGGTTCGCCATCTGCACATC<br>TCAAGTTTAGGGATTCGTACATGGTTAAGCGACCTCGCGGAATGAGGTATAAGCCAATCCAAGATAGACGGGAGTGGCCCCGCCAGTAGAAGGGCGTGAGTGTCAAACTGTGAC<br>GCAGTGATTCCCACTGTTTAGGGACGCCGGTTCTCACTAGTGCAAGGCAATCATGCGTACCTCGCGTTTTGCTGGAAGCATCAGACCACAGTCACACGAGTACATTTATTCGTTT<br>CATGCATGCTGCTATTTACATTTGGGAACTAAGCTATACATTGTTGTGACTGCAAACCTTGCAAAGATCATGGAGGAGCTCCCTACACGGTTTTCATAAAGTTGACAGGCAATCGT<br>CCCCACCTAGGTTACGCTCCCGCATGGGAAGTAATGAAAGCGGTATTCAAGCACCAACGAGAACACTCCGTCTTCCCGAGGTCTTCTATTAGGAAACATTTTGCAATAAAGTAAA<br>TTAAGGACTCGGAATTATGGCAATCAGAAAACCAGACACGACTAGTCATCAGCCCATTCACCGTTGTCCAGAATCTGCACCCGTAGATGGTCTAGTTCTACCGAGCTAGATTTCTA<br>CGTGGTGGAAACTGACCCTTCAAGGTATAGTCGCCTCAATGTCACAAAGGAAAAGGGATAGGTGTCCTCTGGTGACAGTAGATATGGATAGCATCAAACCAACTCTGGAAACATA<br>ACCGAACACTATAACATGGAGGTCTGAGACCTTGCAGACTGTGCCAGCATTTAATCAAAAACTGATTAACTTTAATGAGAACTGGCCAGCAAGATGCTTGAGCCCTCCAGACGAG<br>GATTGAATTGTGGAATAGATAGTGTAGGGATCAGAGACAGATTACACTAAAAAGTCGCAAACGAGCGGGCTATGAGCCGAATGACTTCGACATCCTAGTGTTGTGTTGATGATCC<br>CCAAGGTATGTCGGTTGGGACTACACAGGTATAGTGCGCAGACCCGACCGCATCAATAACTTCTGGAAAGAGACACGTGTGAGGTGTGTATCCTAGACTATCACCTATGGAATTT<br>GCGATGCTTGGCACAATCTGTGAAAAAGTACATTGAACCCAGGCGCCGTTATGCGTTGTCAGGGGAGTGCCAGAAAACGTATGTGGTTGATACCAGGACACAGAGTTTCCGCGA<br>AGGCCACTGGCTCACTGATTGACCACACCATGCATGTTGAACTGCAGCAATGAGGACGTGAGCTTGCACGCTAAAAATCCAGTGAACCCAGTTCTAGTTCTCATGTGCGAATAGG<br>GCATTGTAGTGAGGCTTATCATGCGAATTGGCTTTGTTGTATGGGGGGTCTGGAATTAAATTAGAAGTAATTAAGACTCTGTGGGTGTCTTGTTTACTGATCCCTAGGTTAGTTAA<br>CAGACACCTCCAGTAATTGAGAAAAATGCCCAAAAATACAATTTGCAAAATGTTATATGCAATGACCGGACCGACACCAAATGATCAATTAATGATATATTGAAATGCCTAATCTTA<br>CTAACAAGGACTGCCAGATGTTGGGGAATGTTTTCTTTTGTCGAAAAAAGGAATCGAAGTCCAGAGCTTCGACTTTCATACAATACGGCATCGAGTCAGTGCAACGAATATAGCG<br>ATGTAATCGGTTGTGTGTTTGGTTCTACCCACCGGTAGAGGATCCATCCATGACGTGCGGAACATAATTGAGAGTGGCCAAACCCTCTACCACTAATTAGTCGGGTACCAAAAGC<br>CCAGATTGATGTGCCGGGCTCATCACTGGCTTACAAGGTCTGAAGAGGTGTCTTTATCCACTGCGAACACATGAGGAATGAGTACAAGGCCGCAATCGCAAAGTTCTGGAAATA<br>GAACCAGGGACGGACATTCACTGATCTAGAACCAGCTTGAGAGGGGCGATTATAGTTGGGAATTAGTTGAACGACACCCATCATTCAAATGTTTGTTCGTCCGCGGTTCGCATAG<br>GG |
| LMLv1-T08 | TAATACGACTCACTATAGTTGCAATGGCTGGCGGTAATATTGTTCTGGATATTACCAGCAAGGCCGATAGTTTGAGTTCTTCTACTCAGGCAAGTGATGTTATTACTAATCAAAGAA<br>GTATTGCTACAACGGTTAATTTGCGTGATGGACAGACTCTTTTACTCGGTGGCCTCACTGATTATAAAAACACTTCTCAGGATTCTGGCGTACCGTTCCTGTCTAAAATCCCTTTAA<br>TCGGCCTCCTGTTTAGCTCCCGCTCTGATTCTAACGAGGAAAGCACGTTATACGTGCTCGTCAAAGCAACCATAGTCTGTGAATGGCAGACCTTTGTTCTTAAAGAGTGCGTTATC<br>GGTTCCCTATTGAGTAGTAAACATCGGCCGCTTTCATATATTGCTCAAGCCCACGTCTATTGAACATGTCTCGCATGTTGGCTGAGTTCGGAACCCTTGGTACTACGTGCAGTTGA<br>CAATGCATCTAGAGTAGCCTCCACATGGCAGTGAGATATGTATAATTAAACATGGATTTGTAATGATTTCCGAGAGGCAGGTGTCCAATCATCCATCAGGGTTTGCTCCACCATAC<br>ATGGGCATACGACAAATGGAAGGGGGATTTTAGCAATGCCACAATCGTCATGTATTGTAACCATGTATTAGGAAGAGTGGGAGAACAAGATACCATAAAACCAACAGAGAAAGGA<br>AGAATTGCGCTACAGACTACCAGATATGTAGTCAAAAATACATACTCGATATTACATGGTCAAAAGTATTCAATAGTACTTAATGAAATAAATGCCGCCTCATGTGCCACCTGATGA<br>GCGGTTAAGTGTAAACAAACAGGTTTCTTTACAATGAGTTTGTTCCAGTATAAACCAGTTGAATACAAGGATAAAAATCCAAAGCTGCTACACCGGGATAAGGAAATGGCTGTAAA<br>CAAGTATGACTCGACGTAGCGTTAAGGAAACGCGTCCAAACCTAGAGAATTAGCGTTATGATGCAAACCAATACTGCGAAAGCCAATAGCCCAATTATGGGTACGAGGATGGAAT<br>GTCAGGTCACTTAGTCCCAAACACCACATGAGGTGTTACATTAGTTAAGACAGTTATGGACGTTGCAGGAGCAATGACTACTGCTGGTCCAACCAGCGCAATTGAGGCCTTGACC<br>AATTGCTGCAAGGCCCTTGTCAGATTTATGTCATTCTAATACAGTGTTCTCGCGGGCTGAATTCAAGCTTAAGAAGAATATTCTTGCAAAAGACACAGTAACGGAACGAGTTTGCG<br>GCCTGGCTAAATATTTCTGTCCAGTGAGACACAAAAACATTTAGACTGGCACCAACTCTTGCAGATTGGCGGGTGGGTCGCACGTCCGCCCTACGCGAGTACAACTGCGCTACT<br>TCATCACATTCTGAGACAGTTGGATTCCGGGATCCATGTAACGCATCCCAACCGAGCCCCTTTGTATTCGGGCTCTACACGTGTACTCACGTTGCAATTGATTCAATTTCAGTTGC<br>CACTCCATAGGCTCCGGTGCCGAGGGGTAAATCCCAAGGTTGTTTTGTCCTTCCCCCACAAACTAAACGAGGGACATGGGCTACGGATAAGAGCTCGAACCCTAAGAGGTAACA<br>GGGCCCACTGAGAGTGAAAATTATGCTCCTTCGCCCGGGCAAACATGAGGACAAGTGCCTTGTCTGGGTGTAACCACCGACTGAGGGTGCTTGTATAAACTGTGTGTCAAAAAG<br>TAATGTATGTCGGGGGTAATAGTAGGCTTTGGAAGCATCAGAGTGTAACTTCATTAATGCCATCAAGCCCTGGCCAAAAGCTCACGATATTGGCATAGTTCGCCATCTGCACATCA<br>CAAGTTTAGGGATTCGTACATGGTTAAGCGACTTCGCGGAATGAGGTTTAAGCCAATCCAAGATAGACTGGAGTGGCCCCGCCAGTAGTAGGGCGTGTGTGTTAAACGGTGACG<br>CAGTGATTTCCACTGGATATGGGCGTCGGTTCTCAATAATGCAAGGCAATCATGCGTACCTCGCGTTTAGCTTGAAGCATCAGACCACACTCACATGAGTACATTTATTCGTTTCA<br>TGCATACTCCTTTTTACCTTTTGGAACTAAGCTATGCATTGTTGTGACTGCAAACCATGCAAAGATCATGGTCGAGAACCCTACACGGTTTTCATAAAGATGCCGAGCAATCGACC<br>ACACCTAGGTTACGCTCCTGCATGGGAAGTAATGAAAGAGGTATTCAAGCACCAACAAGAACCCTCCGTCTTCTCGAGGACTTATATTAGGAAACATATTGCAATAAAGTAAATTA<br>AGGACTCGGAATTATGGCATTCAGAAAAGCAGACACGACCAGTCATCTGCCCATTCACCGTTGTCCAGAATCTGCACCCGTAGATCGTTTAGTACAACCGAGCTAGATTTCTACG<br>TGGTGGAAACAGTCCCTTCCAGGTATAGTCGCCTCAACGGCTGAAAGGAAAAGGGATAGGTGTCCTCTGGTGACAGAAGAGATGGATAGCATCAAACCAACTCTGGAAACATAA<br>CGGAACACCAAAACATGGAGGTCTGAGACCTTGCAGACTGTGCCAGCAATTCATAAAAAACTGATTAACGTCAAGGAGAACTGTCCTGCAAGATGCTTGAGCCCTAAAGCCGAG<br>GATTGAATTGTGGAATAGATAGTGTAGGGTTCGGAGACATATTACACTAAAATGTCGCAAACGAGCGCGCTATGAGCCGAATGACTTGGACATACTTGTGTTGTGTTGATGATGC<br>CCAATGCATGACAGTTTGGACTCCAGAGGTATAGTGCGCAGACCCGACCGCATCAGTAAATTCTGGAATGCGACACGAGTGAGGTGTGTATCCTAGACTATCACCTATGGAATTT<br>GCGATGCTTGGCACAATCCGTGAAAAAGAACCTTGAACCCTGGCGTCGTTATGCGTTGTCAGTGGAGTGCCAGAAAACGCATGTGGTTGATACCAGGACACAGAGTTTCCGCGA<br>GGCCCGCTGGCTCACTTATTTACCACCCCATACATGTGGAACAGCAGCAATGAGGACGCGAGGTTGCACGCTAATAATGCAGTGAACCCAGTTCTGGTTCTCATGTGCGAATAG<br>GGCATTGTAGTAAGGCTTATTATGCAAATTGGCATTGTTGTATGGGGGATCTGGAATTAAATTAGAAGTTGATAAAACTCTGTGGGTGTCTTGTTTACTGATCCCTAGGTTAGTTAA<br>CAGACACCTCCAGTAATTGAGGTAAAAGCCCCAACATACAACTTGCAAAATTTCATATGCAATCACCCGACCAACATCAAATGATGAATTAATGATATATTGGAATGTCTAATCTTA<br>CTAACAAGGACTGCCAGATGATGGGGGATGTTTTCCTTTGTTGAAAAAAGGAATCGAAGTCCAGAGCTTCGACTTTCATACCATACAGCATCCAGTCAGTGGAACGAACATAGCG<br>ATGAAATCGGTTGTGAGTTTGGTGCTACACACCGGTAGAGGATCCATCCAAGACGTGCGGAACATAATTAGGATTGTCCAAACCCTCTATCAACAATTAGACGGGTACCAAAATC<br>CCAGATTGATTTGCCGGGGTCATCACTGGCTTACAAGGTCTGAAGAGGTGTCTTTATCCACTGGGGACACATGATGAATCAGTACAGGGCGTCAATGGCAAAGTTCTGGAAATAC<br>AACCAGGGACGGACATTCACTGATCTAGAACCAGCTTGAGAGCGGCGATTATAGTTTGGAACCAGCTGAACGACACCCATCATTCAAATGTTTGTAAGTCCGCGGTTACCATAGG<br>G |
| LMLv1-T09 | TAATACGACTCACTATAGTTGCAATGGCTGGCGGTAATATTGTTCTGGATATTACCAGCAAGGCCGATAGTTTGAGTTCTTCTACTCAGGCAAGTGATGTTATTACTAATCAAAGAA<br>GTATTGCTACAACGGTTAATTTGCGTGATGGACAGACTCTTTTACTCGGTGGCCTCACTGATTATAAAAACACTTCTCAGGATTCTGGCGTACCGTTCCTGTCTAAAATCCCTTTAA<br>TCGGCCTCCTGTTTAGCTCCCGCTCTGATTCTAACGAGGAAAGCACGTTATACGTGCTCGTCAAAGCAACCATAGTGTGTGAATGGAAGACCTTTGTTCTTAAAGAGTGAGTTAG<br>CGGTTCCTTATTGTGTAGTAAACATCGGCCGCTTTCTTATAATGCTCAAGCTCACCTCAATTGAACATGTCTAGCATGTTTGCTGAGTTCGGAGCCCTTGGTACGACGTGCAGCTG<br>ACAATGCATCTAGAGTACCCTCCACAAGGCAGTGATATATGTATAATTAAACATGGATTTGTAATGATTTCCCAGTGGCCGTTGGCCAATCACCCATCAGGGTTTCCTCCACCATA<br>CATGGGTATACGACAAATGGAAAGGGGATTTTATTAATGCCACAATTGTCATGGATTGTAACCATGTATTAGGTAAAGTGGGAGAACAAGATACCATACAACCAACAGAGAGAGGA<br>AGAATTGCGCTACAGACTACCAGATAAGTAGTCAAAAATACATACTCGATCTTACACAGTCAAAATGATTGAATAGTACTTAATGAAATAAATGCCACTTCATGTACCACTTGATAA<br>GCGGTTAAGTGTAAACACACAGGTTTCTTTACAATTAGTTTGAACCTGTATAAACCAGTTAGATACAAGAATAAAAATCCAGGGCTGCAACGCCGGGATAAGGAAATGGCTGTAAA<br>CCAGTATGACTCGAAGCAGCATTAAGGAAACGCGTCCAAACCTAGGGAATTAGCGTTATCATGCAAACCACTACTGCGATAGCCAATAGCCCAATGATGGGAACTAGTATAGAAT<br>GTCAAGTCACTTAGTCCCAAACACCCCATGAGGTGTTACATTAGTTAAGATAGTTAAGGCTGCTGCAAGAGCAATGACGACTGCTGTTCCAACCAGCGCAATTGAGGCCTTTACC<br>AATTGCTGCAAGGCCCTTGTCACAGTTATGTCATTTTAATACAGTGTTCCCGTAGGCAAAATTCAAGCTTAAGAAGGATATTCTTGCAAAAGGCATAGTAACCGAACGAGTTTGCG<br>GCCTGGCTAAATAATTCTGGCCAGTGAGACACAAAAACATTTAGACTGGCACCAACTTGTGCAGATTGGCGGGTGGGTGGCAGGTCCGCCCTATGCGAGTACAACTGCGCTACT<br>TCATCACATTCTGAGACGGTAGAAAACCGGGATCCACGTAACGCATCCCAACCGAGCCCCTTTTTATCCGGGCTCTACACGTGAACTCACGTTGCAAGTGATTCAAGCTCAATTG<br>CCACTCCATAGGCTCCAGTGCCTAGGGGTAAATCCCAAGGATGTTTTGTCCTTCCCCCACAAACTAAAGGAGGGACATGGGCTACGGTCAAAAGATCGAACCCTAAGAGGTAAC<br>GGGGCCCCATGACAGTGAAAATTATGCTCCTTCGCCCGGGCGAACATGAGGACAAGTGCCTTGTCTGCGTGTAACCATCGACTGAGGGTGTATGTATAAACTGTTTGTAAAAAAG<br>TAATGTATGTCGGGGGCAATAGTAGGCTTTGGCAGCAGTAGAGTGTACCTTCATTAATGCCATCAAGCCCTGCCCGCAAGCACACGATATTGGCAGAGTTCGCCATCTGCACATC<br>TCGAGTTTGGGGATTCGGACATGGTTAAGCGACCTCGCGGAATGAGTTATAAGCAAATCCAAGATAGTCTGGAGTGGCCCCGCCAGTAGTAGGGCGTGTGTGTTAAACTGTGAC<br>GCAGCGAATCCCACTGGACATGGGCGCCGGTTCTCAATAGGGCAAGGCACTCATGAGTACCTCGCGTTTTGCTTGAAGCATCAGACCACACTCACATGAGCACATTTATTCGTTT<br>CATGCATGCTCCTATTTACCTTTTGGAACTAAGCTACGCATTGTTGTGAATGCAAACCTTGCAAAGATCATGAAGGAGCACCCTACACGGTGTTCTTAAAGATGATTAGTAATCGAA<br>CCCACCTAGGTTACGCTCCCGCATGGGAAGTAATGAAAGCTGTATTCAAGCACCAACAAGAGCACTCCGTCTTCCCGAGGGCTTATATTAGGAAACATATTGCAATAAAGTAAATT<br>AAGGACTCGGAATTATGGCATTCAGAAAACCAGACACGACCAGTCATCAGCCGATGCACCGTTATCCACAATCTGCACCCGTAGATGGTTTAGTTCAGCCGAGCTAGATTTCTAC<br>GTGGTGGAAACAGACCCTGCAAGGGATAGTCGCCTCATTGTCTGATAGGAAAAGGGATAGGTGTCCGCTGGTGACAGTAGATATGGATAGCATCAAACCAACTCTGGAAACATA<br>ACATAACACCAAAACGTGGAGGCCTGAGACCATGCAGACTGTGCCAGCAATTAATCAAAAACTGAGTAACTTCAAGGAGAATTGGCCAGCACGATGCTTGAGCCCTCAAGCCGA<br>GGATTGAATTGTGGAATAGAAAGTGTAGGGTACAGAGACTTATTACACTAAAAAGTCGCAAAGGAGCGGGCGATGAGCCGAATGACTTGGACATACTTGTGTTGTGTTGATGATC<br>CCCAGTGCATGACAGTTTGGACTCCACAGGTATAGTGCGCAGACCCGACCGCATCAATAACTTCTGGAATGAGACACGTGTGAGGCGTGTATCCTAGACAATTACATATGGAATT<br>TGCGATGCTTGGCACACTCTGTGAAAAAGAACATTGAACCCTGGCGTCGTTATGTGTTGTCAGGGGAGTGCCAGAAAACGCATGTGGTTGATACCAGGACACAGAGTTTCCGCG<br>AAGGCCACTGGCTCACTAATTTTCCACACCATACATGTGTATCTGCAGCAATGAGGACGCGTGGTCGCACGCTAAAAATCCAATAAACCCAGTTCTGGTTGTCTTGTGCGAATAG<br>GGAATTGTAGTGAGGCTTATTATGCAAATTGGCATTGTTTTATGGGGGATCTGGTATTAAATTAGAAGTAATTAAGACTCTGTGGGTGTCTTGTTTACTGATCCCTAGGTTAGTTAA<br>CAGAGACCTCCAGTAATTGAGAACAATGCCCCAAGATACAACATGCAAAATGTCATATGCAATCACCGGACCGACACCAAATGATGGACTAATGAGATATTGGAATGTCTAATCTT<br>ACTAACAAGGACTGCCAGTTTTGGGGCCATGTTTTCTTTTGTTGGAAAAAGTAATCGAAGTCCAGAGCTTCGACTTTCATACATTACAGCATCCAGTCAGTGGAACGAACATAGCG<br>ATGTAATACGTTGTGTGTTTGGTTCTACACACCGGTAGAGGATCCATCCTTGACGTGCGCAACATAATTGGGAGTGACCAAACCCTCTACCACCAATTAGACCGGTACCAAAATC<br>CTAGCTTGCTGTGCCGGGGTCATCACTGGCTTACAAGGTCTGAAGAGGCGTCTTTATCCACTGGCGATACATGAGGAATCAGTACAGGGCCCCAATCGCAAAGTTCTGGAAATA<br>CAACCAGGGACGGACATTCACTGATCTAGAACCAGCTTGAGAGCGGCGATTATAGTTGGGAACCAGCTTAACGACACCCACCATTCAAATGTTTATCCGTCCGCGGTTCCCATAG<br>GG |
| LMLv1-T10 | TAATACGACTCACTATAGTTGCAATGGCTGGCGGTAATATTGTTCTGGATATTACCAGCAAGGCCGATAGTTTGAGTTCTTCTACTCAGGCAAGTGATGTTATTACTAATCAAAGAA<br>GTATTGCTACAACGGTTAATTTGCGTGATGGACAGACTCTTTTACTCGGTGGCCTCACTGATTATAAAAACACTTCTCAGGATTCTGGCGTACCGTTCCTGTCTAAAATCCCTTTAA<br>TCGGCCTCCTGTTTAGCTCCCGCTCTGATTCTAACGAGGAAAGCACGTTATACGTGCTCGTCAAAGCAACCATAGTCTGTGAATGGAAGACCTTTGTTCTTAAAGAGTGAGTTTGT<br>GGTTCCCTGTTGAGTAATGAACATCGGCCGCTTTCTTATATCGCTCAAGTTCACCTCAATTGAACATGTTTATCATGTTTGCTGAGTTCGGAGCCCACGGTACGACGTGCAGTTGA<br>CAATGCATCTAGAGTAGCCTCCACATGGCAGTGAGATATGTATAATTAAACATGGATTCGTAATGATTTCCGAGTCGCAGGTGGACAATCACCCATCGGGGTTTGCTCCCCTATAC |

| | |
| --- | --- |
| | ATGGGAATACGACAAATGGAAGGGGGATTTTAGCAATGCCACAATTCTCATGTATTGTAACCATGTATTAGGAAAGTTGGGAGAACAAGTTACCTTAAAACCAACAGAGAGAGGAA<br>GAATTGCGCTACAGGCTACCAGATGAGTAGTCAAAAATACATACTCGATCTTAGATGCTCAAAATTATTGAAAAGTACTTAATGAAATCAATGCCACCTCGTGTACCACCTGATAAG<br>CGGCTAAGTGTAAACAAACAGGTTTATTTACAATCAGTTTGATCCAGTATAAACCAGTTGAATACAAGGTTAAAAATCCAAGGCTGCTACGCCGGGGTATGGAAACGACTGTAAAC<br>CAGTATGACTCGAAGCATCATTAAGGAAACGAGTCCAAACCTAGGGAATTAGCGTTATCATGCAAACCAATACTGCGATAGCCAATAGCCCAATGATGTGAACTAGGATGGAATG<br>TCAAGTTATTTAGTCCCAAACACCCCATGAGGTGTTACATTCGTTAAGACAGTTAAGGCCGCTGCGGGAGCAATGACTACTGCTGGTGCAACCAGCGCAATGGAGGCCTTTACCA<br>ATCGCTGCAAGGCCCTTGTCAGAGTTATGTCAATTTAATACAGTCTTCTCGCAGGCAAAATTCAAGCTTAAGAAGAATATTCTTGCAAAAGTCACAGGAACGGAACGAGTTGGCGG<br>CCTGGCTAAGTAATTCTGTCCAGTGAGACACAAAATTATTTAGGCTGGCACCAACTCTTGCAGATTGGCCGGTGGGCGACACGTCCGTCCTATGCGAGTACAACTGCGCTACTTC<br>ATCAAATTCTGAGACAGTAGTAATCCGGGATCCATGTAACGCAGCCCAACCGAGCCCCTTTTTATCCGGGCTCTACACGTATACTCACGTTGCAAGTGATTCAAGTACAGTTGCC<br>ACTCCATAGGCTCCGGTGCCTAGGGGTAAATCCCAAGGATGTCTTGTCCTTTCCTCAGAAACTAGAGGAGGGACAAGGGCTACGGTCAAGAGCTCGAACCCTAAGAGATAACAG<br>GGCCCCATCAGAGTGAAAATTATGCACCTTCGCCCGGGCTAACAGGAGGACACGAGCCTCGCCTGGGTGTAACCACCGAATGAGGGTGCTTGTATAAACTGCTTGACAAAAAGT<br>AATGGATGTCGGGGGCAATAGAAGGCTTTGGCAGTAGTAGAGTGTACCTTCATTAATGCCATCAAGCCCTGCCCAAAAGCACACGATACTGGCAGAGTTAGCCATCTGCACATCT<br>CAGGCTTAGGGACTCGTACGTGGTTAAGCGACCTCGCGGAATGAGGTATAAGACAATCCAACATAGAGTGGGGTGGCCCCGCCAGTAGTAGGGCGTGTGTGTTAAACTGTGTC<br>GCAGTGATTCCCACTGTATATGGGCGCCGGTTGTCAATGGTGCAAGGAAATCATGCGTACCTCGCGTTTTGCTTGAAGCATCAGACCACACTCACATGAGTACATTTATTCGTTTC<br>ATGCATGCTCCTATTTAACTTTTGTAACTAAGCAATGCATTGTACTGACTGCAAACCTTGCAAAGATCATGGAAGAGCACCCCAAAGGCTTTACATAAAGATGACAAGCAATCAACC<br>CCACCTCGGTTACGCTCCCGCATGGGAAGTAATGAAAGCGGTATTCCTGCACCGACAAGAACACTCCGTCTTCCCGAGGACTTATATTAGGACACATATTGCAATAAAGTAAATT<br>AAGAACTCGGAATAATCGCATTCAGAAAACCAGACACGACCAGTCATCAGCCCATTCACCGTTGTCCAGAATCTGCACCCGTAGATGGTTTAGTTCAACCCAGCTAGATTTCTAC<br>GTGGTGGAAACAGAGCCTTCAAGGGATAGTCGCCTCAATGTCTGAAAGCAAAATGGATAGGTGTCCTCTGGTGATAGTAGATATGGATAGCACCAAACCAACTCTGGAAACATAA<br>CAGAACACCAAAACTTGGATGTCGGAGGCCTTGCAGACTGTGCCACCAATTAATCAAAAACTCATTAATTTCAAGGAGAACTGGTCAGCACGATGCTTGAGCCCTCAAGCCGAGG<br>ATTGAATTGTGGAATAGATAGTCTAGGGTTCAGAGACATATTACACTAAAAAGTCGCACACGAGCGGGCTATGAGCCGAATGAGTTGGACTTATTTGTGTTGTGTTGACGATCCCC<br>AATGCATGCCAGTTTGGAATCCACAGGTATTGTACGCAGACCCGACCGCAACAATAACTTCTGGAGTGAGACACGTGTGAGGTGTGTATCCAAGACTATCACCTATGGAATTTGC<br>GATACTTGGCACAATCTGTGAAAAAGAACATTGAGCCCTGCCGTCGTTATGCGTTGTCAGGGGAGTGCCAGAAAACGCATGTGGTTGAGACCAGGACGCAGAGTTTCCGCGAAG<br>GCCACTGGCTCAGTGATTTACCACACCATACATGTGGAACTTCGGCAATTAGGAAGCGAGGTTGCACGCTAAAAGTCCAGTGAACCCAGTTCTGGTTCTCAAGTGCGAATAGGAC<br>ATTGTAGTGAGGCTTATTTTGCTGATTGGCATTGTTGTATGGGGGATCTGGAATTAAATTAGAAGTAATTAAGACTCTGTGGGTGTCTTGTTTAAGGATCCCTAGGTTAGCTAACAG<br>ACATCTCCAGTAATTGAGAAAACTGCCCCAAAATACAACTTGCAAAATGTCATAAGAAATCACCGTACCGACACCATATGATGAACTAATGATATATTGGAATGTCTAATCGAACTA<br>ACAAGGACTGCCACGTGTTGGGGCATGATTTCTTTTGTTGAAAAAAGCAATCGAAGTCCAGAGCTTCGACTTTCATACAATACAGCATCCAGTCAGTGGAACGAACATAGCGATG<br>TAATCTGTTGTGTGTTTGGTTCTACACACCGGTAGAGGATCCATCAAAGACGGGATGAACATAATTGGGAGTGGCCACACCCTCTACCACCAATTAGACGGGTACACAAATCCCG<br>GATTGATGTGCCGGGTTCATCACTGGCTTACAAGCTCTGAAGAGGTGTTTTTAACCACTGTGGACACATGAGGAATCAGTACAGGACCGCAATCGCAAAGTTCTGGAAATACAAC<br>CGGGGACGGTCATTCACTGATCTAGAACCAGCTTGACAGCGGCGATTATAGTTGGGAACCAGCTGAACGACACCCATCATTCAAATGTTTGTACGTACGCGGTTCCCATAGGG |
| LMLv1-T11 | TAATACGACTCACTATAGTTGCAATGGCTGGCGGTAATATTGTTCTGGATATTACCAGCAAGGCCGATAGTTTGAGTTCTTCTACTCAGGCAAGTGATGTTATTACTAATCAAAGAA<br>GTATTGCTACAACGGTTAATTTGCGTGATGGACAGACTCTTTTACTCGGTGGCCTCACTGATTATAAAAACACTTCTCAGGATTCTGGCGTACCGTTCCTGTCTAAAATCCCTTTAA<br>TCGGCCTCCTGTTTAGCTCCCGCTCTGATTCTAACGAGGAAAGCACGTTATACGTGCTCGTCAAAGCAACCATAGTCAGTGAATAGAAGACATTTGTTCTTAAAGAGTGAGTTAGC<br>GGTTCCCTATTGAGTAGTACACATCGGCCGCTTTCATATATTGCTAAAGCACACCTCAATTGAACATGTCTAGCATCTCTGCTGATTTCGGAGCCCTTGGTACGACGTGCAGTTGA<br>CAATGCATCTAGAGTAGCCTCCGCATGGCAGTGAGATATGTAAAATTAAACCTGGATTTATAATGATTTCCGAGTGGCAGGTGGCTAATCACCCATCAGGGTTTGCTCCACCATAC<br>ATGCGTATACGACAAATAGAAGGGGGATTTCAGCAATGCCACAATTGTCAAGTATTGTAACCATGTATTGGGAAAAGTGGGAGAACTAGATACCATAAATCCAACAGAGAGAGGA<br>AGAATTGCCCTACAGACTACCAGATAAGTAGTCAAAAAGACATACTCGATCTTACATGGTCAAAATTATTGAATAGTACTTAATGAAATAAAAGCCACCTTATGTACCACCTGATGC<br>GCGGTTAAGTGTAAACAAACAGGTTTCTTTACAACCAGTTTGATCCAGTATAGACCAGTTGAAGGCAAGGATAAAATTCCAAGGCTGTTACGACGGGATTAGGAAATGTCTATAGA<br>CCAGTATGACTCGAAGCAGCATTAAGGAAACGCGTCCAAACCTGGGGAATTAGCGTTATCATCCAAACCAATACTGCGACAGCCGATAGCCCAATGATGGGAAATAGGATGGAA<br>CGTCAAGTCCCTTAGTCCCAAACACCCCATGGGGTGTTACATTAGTCAAGACAGTTAAGGCCGCTGCAGGAGCAATGACTACTGCTGGTCCACCCAGCGCAATTGACGGCTTTA<br>CCAATTGCGGCAAGGCCGTTGTCATAGTTATGTCATGCAAATATAGTGTTCTCGCAGGCAAAATTCAAGCTTAAGAAGAATATTCTTGCAAAAGACACAGTGACGGACCGAGTTTG<br>CGGCCTGGCTAAATAATTCGGTCCAGTGAGACACAAAAACATTTAGACTGGCACCAACTCTTGCAGATTGGCGGGTGGGTGGCACGTCCGCCCTATGCGAGTACAACGGCGCTA<br>CTTCATCAAATTCTGATACAGTAGAAATCCGGGATCCATGTAACGCGTCCCAACCGAGCCTCTTTTTATCCGGGTTCTACACGTATACTCACGTTGCAAGTGATTCAAGTTCAGAT<br>GGCACTCCATAGGCTCCGGTCCCTAGGGGTAAATCCCAAGGATGGTTTGTCCTTCCCCCACAAACTAGAGGAAGGAAATGGGCTATGGTCAAGAGCTAGGACCCTAAGAGGTAA<br>CAGGGCCCCATGTGAGTGAGACTTATGCTCCTTCGCCCGGGAAAACCTGAGGACAAGTGCCTTGTCTGGGTGTAACCACCGACTGAGGGTGCTTGTATAAACTGTTTGTCAAAA<br>AGTAATGTATGCGGGGTGCAATAGTAGGCTTTGGCAGCAGTAGAGTGTACCTTCATTAATGGCATCATGACCTGCCCAAAAGCTAACGACATTGGCAGAGTTCGTCATCTGCACA<br>TCTCGAGTTTAGGGATTCGTACATGGTTAAGCGACCTCGCGGAATGAGGTATAAGCCAATCCAAGATAGACTGCAGTCGCCCAGCCAGTTGTAGGGCGTGTGGGTTAAACTGTG<br>ACGCAGTGATTCCCACTGGATATGGGCGCCGGTTCTCAATAGTGCAGGGCGATCATGCGTACCTCGCGTTTTGCTTGAAGCATCAGACCGCGCTCACATTAGTACATTTATTCGT<br>TTGATGCACGCTCCTATTTACCTTTTGGAACTAAGCTATGCATTGTTGTGACTGCAAACCTAGAAAAGATCAAGGAGGAGGACCCTACACGGTTTTCATAAAGATGACAAGCAATC<br>GACCCCACCTAGGTTACGCTCCCGCAAGGGAAGTAATGAAAGCGGTCTTCAACCACCAACAAGAACACTCCGTCTTCCCGAGGACTTATATTAGGAAACATATAGCAATAAAGAA<br>AATTAAGGAATCGGCATTATGGCATTCAGAAAATCAGACAAGACCATTCATCAGCCCATTCACCGTTGTCCAGAACCTGCACCCATAGATGGTGTAGTTCAACAGAGCTAGATTTC<br>TAGGTGGTGGAAACAGACCCTTCAAGGGATAGTCGCCTCAATGTCTGAAAGGAAAAGGGATTGGAGTCCTCTCGTGACAGAAGATATGGATAGCATCAAACCAACTCTGGAAAC<br>ATAACAGAACACCAAAACATGGAGGTCTGAGACCTTGCAGAAGATGCGAGCAATTAATCCAAAACTGATTAACTGCAAGGAGAACTGGCTAGCTAGATGCTTGAGCCCTCAAGCC<br>GAGGATTGAATTGTGGAATAGATAGTGTAGGGTTCAGAGACATTTTTCACTGAAAAGTCGCAAACGAGCGGGCCGTGAGCCGAATTACTTGGACATACTTGTGTTGTGTTGATGA<br>TCCCCAATGCATGACCGTTTGGACTCGACAGGTATCGAGCGTAGACCCGACCGCATCAATAACTGCTGGAATGAGACACGTGTGAGGTATGTATCCTAGAGTATCACCTATGGAA<br>TATGCGATGCTTGGCACAATCTATGAAAAAGGACATTGAACCCTGGCGTCGTTATGCGTTGTGAGGGGAGTGCCAGAAAACGCATGTGGTGGATACCAAGACACAGAGTTTCCG<br>CGAAGGCCACTGGCTCACTGGTTTACCAGACAATACATGTGGAACTGCAGCAATGAGGACGCGAGGTTGCACGCTAAAAATCCAGTGAACACAGTTCAGTTTCTCATGTGCGAAT<br>AGGGCAGTATAGTGAGGCTTATAATGCAAATTGGCATTGTTGTTTGGGGGATCCGGAAATAAATTAGGAGTAATTAAGACTGTGTGGGTGTCTTGTTTCCTGGTCCCTAGGTTAGT<br>TAACAGACACCTCCAGGAATTGAGAAAAATGCCCCAAAATACAACTTGCATAATGTCATATGAAATCACCGGACCGACACCAAACGATGAATTAATGATAAATTGGAATGTCTAATC<br>TTACTATCAAGGACTGCCAGATGTTGGGGCATGTTTTCTTTTGTTGAAAAAAGGAATCGAAGGCCAGAACTTCGACTTTCATACAGTACAGCATCCAGTCAGTCGAACGAACATAG<br>CGATGTAATCGGTTGTGTGTTTGATTCTACACACCCGTAGAGGATCCATCCATGACGTGCGGAACATAATTGGGAGTGGCCTAACCCTCTACCACCAATCAGACGGATACCAAAA<br>TCCGAGATTGATGTGCCGGGTTCATCACTGGCTTACAAGGTCTGAAGAGGTGTCTTTATTCACTAGGGACACATGAGGAATTAGTCCAGGGCCGCGATCGCAAAGTTCTGGAAAT<br>ACAACCAGGGACGGACATTAACTGATTTAGAACCAGCTTGAGAGCGCCGATTATAGTTGGGAACCAGCTTAACGACACCCATCATTCCAATGTTTGTGCCTCCGCGGGTCCCATA<br>GGG |
| LMLv1-T12 | TAATACGACTCACTATAGTTGCAATGGCTGGCGGTAATATTGTTCTGGATATTACCAGCAAGGCCGATAGTTTGAGTTCTTCTACTCAGGCAAGTGATGTTATTACTAATCAAAGAA<br>GTATTGCTACAACGGTTAATTTGCGTGATGGACAGACTCTTTTACTCGGTGGCCTCACTGATTATAAAAACACTTCTCAGGATTCTGGCGTACCGTTCCTGTCTAAAATCCCTTTAA<br>TCGGCCTCCTGTTTAGCTCCCGCTCTGATTCTAACGAGGAAAGCACGTTATACGTGCTCGTCAAAGCAACCATAGTCCGTGAATGAAAGACCTTTGTGCTTGAAGAGTGAGTTAG<br>CGGTTCCCTATTGAGTAGTAAACATCGGCCGATTTCTTATATTGATCAAGCTGACGTCAATTGAACATGTCTAGCACGTTTGCTGAGTTCGGAGCCCTTGGTACGAAGTGCAGTTG<br>ACAATGCATCTAGTGTAGCCTCCACACGGGAGTGAGATATGTATAATTAAACATGGCTTTGTAGTGATTTCCGAGTGGCAGGTGGCCAATCACCCATGAGGGTTTGCTCCACCAT<br>ACATGGGTATACGACTAATGGAAGGTGGGTTTTAGCAATGCCACAATTGTCATGTATTGTAACAATGTATTAGGAAAAGTGGGAGAACAAGATACCAAAAAACCAACAGAGAGAG<br>GAAGAATTGCGCTCCAGACTACCAGATAAGTAGTGAAGAATAGATACTCGATCTTACATGGTCATAATTATTGAATAGTACTTAATGAAATAAATGCCACCTCATGTACCACGTGAT<br>TAGCGGTTAAGCGTAAACAAACAGGTTTATTTAGATCGAATTTGATCCAGTATAAACCAGTTGAATACCAGGATAAAAATCCAAGGCTGCTACGCCGGGATAAGGAAAAGGCTGTA<br>AACCAGTATGACTCAAAGCAGCATTAAGGAAACGCGTCCAAACCTAGGGAATTAGCGTTATCATGGAAACCAATACTACGATAGCCAATAGCCCAATGATGGGAACTAGGATGGA<br>ATGTCAAGCCACTTAGTCCTAAACACCCCATGAGGTGTAACATTAGTCAAGACAGTTAAGGCCACTGCAGGAGCAATGGCTACTGCTGTTCCAACCAGCGCAATTGAGGCCTTTA<br>CCACTTGCTGCAAGGCCGTTGCCAGAGTTATGTCATTTTAATACAGTGTTCTCGCAGGCAAAATTCAAGCTTAACAAGAATATTCTTACATAAGACACAGTAACGGAACGAGTTGG<br>CGACCTGGCTAAATAATTCTTTCCAGTGAGATTCAAAAACATTTAGACTGGTAGCAACTCTTGCAGATTGGCGGGTGGGTGGCACGTCCGCCCTATGCGAGTACAACTGCGCTAC<br>TTCATCAAATTCTGAAACAGTAGAAATCCTGGATCCATGTAACGCATCCCAAGCGAGCCCCTTTTCATCCGGGCTCTACACGTGTACTCACGTTGCAAGTAAGTCAAGTTCACTTG<br>CCACTCCATAGGCACCGGTGCCTAGGGGTAAATCCCCAGGATGTTTTGTCCTTCCCCCGCAAATTAGAGGAGGGATGTGGGCTACGGTTAAGAGCTCGAACCCTAAGAGGTAAC<br>AGGGCCCCATGAGAGTGAAGATCATGCTCCTTCGCCCGAGCAAACATGCGGACAAGTGCCTTGTGTGGGCGTAACCACCGACTGAGGGTTCTTGTATTTACTGTTTGTCAAAAA<br>GTACTGTATGTCGGGAGCAATAGTTGGTTTTGGCAGCAGTAGAATTTACCTTCATTAATGCCATCAAGCCCAGCCCAAAAGCACGCGATATTGGCAGAGTTCGCCATCTGCACAT<br>CTCAAGTTTAGGGATTCGTTCATGGTTAAGCGACTTCGCGGAATGAGGTATAAGCCGATCCAAGATAGACTGGAGTGGCCCCGCCAGTAGTAGGGCGTGTGTGTTAAACTGTGA<br>CGCAGTGATTCCCACTGGATATCGGCGCCACTTCTCAATAGGGCAAGGCAATCATGCGTACCTCGCGTTTTGCTTGAAGCATCAGACCACACTGATATGAGTACATTTCTTCGTTT<br>CATGCATGCTCCTGTTTGCCTTTGGGAACTAAGCTATGCATTGTTATGACTGCAAACCTTGCAAAGACCATGGAGGAGCACCCTACACGGTGTTCATAAAGATGACAAGAAATCG<br>ACCCCACCTAGGTTACGCTCCCGCATGGGAAGTAATGAAAGGGGTATTCACGGACCAACAAGAACATTCCGTCTTCCTGAGGACTTATATTAGGAAACATATTGGAATAAAGTAA<br>ATTAAGGACTCGGAATTAGGGCATTCAGAAAACCAGGCACGACCAGTCATCAGCACAATCACCGTTGTCCAGAATCTGCACCCGAAGATGGTCTAGTTCAACCGAGCTAGATTTC<br>TACGTGGTGGGAACAGACCCTTCAAGGGATAGTCGTTTCAATGTCTGAAAGGAAAAGGGATAGGAGTCGTCTGGTGACAGTAGATATGGAAAGCATCAAACCAACTCTGGTAGC<br>ATAACAGAACACCAAAACATGGAGCTTTGAGACCCTGCAGACTGTGCTAGCAATTAATCAAAAACTGATTAACTTCAAGGAGAACTGGCCAGCAAGATGCTTGAGCCCACGAGTC<br>GAGGATTGAATTGTGGAATAGATAGTGTAGGGTTCAGAGAAATATTACACTTAAAAGTCGCAAACGAGCGGGCTATGACCCGAATGACTTGGACTAACTTGTGTTGTGTTGATGAT<br>CCCCAATGCATGACAGTTTGGACTCCACAGGTATAGTGCGCAGACCCGACCGCATCAATAAGGTCTGGAATGAGACAAGTTTGAGGTGTGTATCCTAGACTATCACCTATGGAAT<br>TTGCGATGCTTGGCACAATCTGTGAAAAAGAGCATTGAACCCTGGCGTCGTTAAGCGGTGTCAGGTGAGTGCCCGAAAACGCATGTGGATGATGCCAGCACACAGAGTTTCCGC<br>CAAGGCCACTGCCGAACTGATTGACCACACCATACATTTGGAACTGCAGCAATGAGGACGCCAGGCTGCACGCTAAAAATCCAGTGAACCCAGTTCTGGTTCTCATGTGCGAAT<br>GGGGCATTGTAGTGAGGGTTATTATGCAAATTGGCATTGCTGTATGGGGGAACTGGAATTAAATTAGAAGTAATTAATACTCTGTGGGTGTCTTGTTTACTGATCCCTAGGTTAGT<br>TAACAGAAACCTCCAGCAACTGAGAAAAATGCCCCAAAATACACCTTGCAAAATGTCCTATGCAATCTCCGGACCGACACCAACTGTTGAATTAATGGTATATTGGAATGTCTAAT<br>CTTACTAACAAGGACTGCCAGATGTTGGGGCATGTTTTCTTTTGTTGAACAAAGGAATCGAAGTCCAGAGCTTCGACGTACATACTATACAGCATCCCGTCAGTGGACCGAACATA<br>GCGTTGCAAGCGGTTCTGTGTTTGGTTCTACACACCGGTAGAGGATCCATCCTTGATGTGCGGAACATAATTGGGAGTGGGCAAACCTTCTACCACCAATTAGACTGGTACCAAC<br>ATCCCAAATTGATGTGCCGGGGTCATCACTTGCTTACAAGGTCTGAAGAGGTGTCATTAACCACTGGGGACAGATGAGGAATCAGTCCAGGGCCGCACTCCCAAAGTTCTGGAA<br>ATAAAACCAGGGACGGACATTCACTGATCGAGAACCAGCTTGAGAGCGGCGATTATAGTTGGGAACCAGCTGAACGACACCCATCATTCAAATGTTTGTACGTCCGCGGTTCCC<br>ATAGGG |
| LMLv1-T13 | TAATACGACTCACTATAGTTGCAATGGCTGGCGGTAATATTGTTCTGGATATTACCAGCAAGGCCGATAGTTTGAGTTCTTCTACTCAGGCAAGTGATGTTATTACTAATCAAAGAA<br>GTATTGCTACAACGGTTAATTTGCGTGATGGACAGACTCTTTTACTCGGTGGCCTCACTGATTATAAAAACACTTCTCAGGATTCTGGCGTACCGTTCCTGTCTAAAATCCCTTTAA<br>TCGGCCTCCTGTTTAGCTCCCGCTCTGATTCTAACGAGGAAAGCACGTTATACGTGCTCGTCAAAGCAACCATAGTCTGTGAATGGAAGAGCTTTGTTCTTAAGGAGTGAGTTAG<br>CGTTTCCCTATTGAGTAGTAAACATCGGCCGCTTTCTTATATTGCTCAAGCTCATCTCAACTGAACATTTCCAGCATCTTTGCTGAGTTCGGAGCTCTTGATACGCCGTGCAGTTG<br>ACTATGCATCTAGAGTTGCCTCCCCATGGTAGTCAGTTATGTATAATTAAACTTGGATTTGTAATGATTTCCGAGTGGCAGGTGGCCAATCACCCATCAGGGTTTGCTTCACGAAA<br>CATGGGTATACGACAAAGGGAAGGGGGATTTTAGCAGTGCCACAATTGTCATGTATTGTCACCAAGTATTAGGAAAAGCGGGAGAACAAGATACCATAAAACTAACAGAGAGAGG<br>AAGAATTGCGCTACAGACTACCAGATAAGTAGTCTAAAATACATACTCGATCTTACAGGGTCAAAATTATTCAATAATACTTATTGACATAAATGGCACCTCATGTACCACCTGATG<br>AGCGGTTAAATGTGAACAAACAGGTTTCTTTACAATCAGTTTGATCCAGTATAAACCAGGGGAATACAAGGATAAAAATCCAAGGCTACTACGCCGAGATCAGGAAATGTCTGTAA<br>ACCAGTATGATTCGAAGCAGCCTTAAGGAAACGCGTCCACAGCTAGTGAATATGCGTTACCATGCAAACCAATACTGCGATAGCCAATAGCCCAATGATGGGAACTAGGATGGAA<br>TGTCAAGTCAGTTAGTCCCAAACACCCCATGAGGTGTTACAGTAGTGAAGACAGTTAAGGCCGCTGCACGAGCAATGACTGCTGCTGGGCCAACCAGCGCAATTGAGGCCTCTA<br>CCAATTGCTGCAAGGCCCTTGTAATGGTTATGTCCTTTTTATACAGTTTTCTCGCAGGCAATATTCATGCTTAAGAAGAATCTTCTTGCATAAGACACAGTAACGGAACGAGTTTGC<br>GGCCTGGCTAACTAATTCCTTCCAGTGGGCCACAAAAACATTTAGACTGGCACAAACGCTTGCAGATTGGCGGGTGGGTGACACGTCCGCCCCATGCGAGTACAACTGCTCTAC<br>CTCATCAAATTTTGAGACAGTAGACATCCGGGATCCATGTAACGCATCCCAACCTAGCCCCTTTTTATCCGGGATCTACACGTGTGCTCACGTCGCAAGTAATTCAAGATCAGTTG |

| | |
|---|---|
| | CTGCACCATAGGCTACGGTGCCTAGGGGTAAATCCCAAGGATGTTTCGTTCTTCCCCCACAAACTAGACGAGGGACATGGGCTACGGTCAAGAGCTCGAACCCTAAGAGGCAG<br>CAGGGCGCCATGAGAGTGCAAATGATGCTCCTTCGCCCGGGCAAACATGAGGACAGGTGACTTGTCTGGGTGTAACCACCGACTGAGGGTTCTAGTATAAAGTGTATGTCAAAA<br>AGTAATGTATGTCTTGGGCATTAGTAGGCATTGGCAGGAGTGGAGTGTACGTTCATTAATGCCATTAAGCCCTGCCCAAAAGCACTCGATATTGGCAGAGTTTGCCATCTGCACA<br>TCTCAAGTTTAGGGATTCGTACATGGTTACCCGACTTCTCGGAATGAGGTATAAGCCAATCCAAGATAGACTGAAGTGGCCGCGCCATTAGTAGGGCGTGTGTGTTAAACTGTGA<br>CGCAGTGATTCCCACTGGATATGGGCTCCGGTTCTCAAGAGTGCAAGGCAATCATGCGTATCTCGTGTTTTGCTTGAAGCATCAGACCACACTCACATGTGTACATTTATACTTTT<br>CATGCATGCTCCTATATACCTTTCGGAACTAAGCTATGCATTGTTGTGACTGCAAACTTTGCAAAGAGCATGGAGTGGCACCCTACACGGTATTCATACAGATGACAAGCAATCGA<br>CCCCACCTAGGTTACGCTCCCGAATGGGAAGTAATGAAAGCGTTATTAAAGCACCAACAAGAACACTCCGACTTCCCGAGGACTTATATTAGGAAACCTATTGAAATAACGTAAAT<br>TAAGGACTAGGAATTATGGCATTCAGAAAAGCAGACACGACCAGTCATCGACCCATTCACAGTTGTCCAGAATCTGCTCTCGTAGATGGTTTAGTTCAATCGCGCTAAATTTATAC<br>GTGGTGGAAACAGACCCTTCAAGGGATAGTCGCCTCAATGTCTGAAAGGACATGGGATAGGTGTGCTCTGGTGACAATAGATATGGAGAGCATCATACCAACTCTGGAAACCTA<br>ACAGAACACCAAAACGTGGAGGTCTGAGACCTTGCAGACAGTGTCAGCAATTAATCAACAACTGATTAATTTCAAGGAGAACTGGCCAGCAAGATGCTTGAGCCCGCAAGCCGA<br>GGATTGAATTTTGGAATAGATCGTGTAGGGTTCAGAGACATATTACAATAAAAAGTCGCAAACGAGCGGGCTATGAGTCGAAATCCTAGGACATACTTGTGTTGTGTTGATGATCC<br>CCAAAGCATGACAGTTTGGACTCCAGAGGTACAATGCGCAGACCCGACCGCATCATTAACTTCTGGTATGAGACACGTGTGAGGTGTGCAGCCTAGACTATGACCTATTGAATCT<br>GCAATGCTTGGCACAACCTGTGAAAAAGAACAGCGAACCCTGGCGTCGTTATGCGTTGTCAGGGGAGTGGCAGAAAACGGATGTGGTTGATACCAGGACTCCGAGTTTCCGCAA<br>AGGCCACTGGCTCGCTGATTTACCATACCATACAGGTTGAACTGCAGCAATGAAGACGCGAGGTTGCACGCTAAAAATCCAGTGAACCCAGTTCTGGTTCTCATGTGCGAATATG<br>GCATTGAGGTGAGGCCAATTATGCAAACTGGCATTGTTGTATGGGGCATCTGGAATTTAATTAGAAGTAATTAAGCCCCTGTGGGTGTCTTCTTTACTGCTCCCCAGGTTAGTTAA<br>CAGACACCTCCAGTAATTGAGAAAAATCCCCCAAAATAATACTTGCAAAATGTCATATGCAGTCACCGGACCCACACCAAATGATGAATTAATGATATATTGGAATGTCTAATCTTA<br>CTAACAAGGACTGCCAGATGTTCGGGCATGTTTACTTTTGTTGAAAAAAGGAATCGAAGTCCAGAGCTTCGACTTTCATACAATATAGCAGGCAGTCAGTGGAACTAACAAAGCGA<br>TAAAATCGCTTGTGTGTTTGGGTATCCACACCGGTAGAGGATCCATCCATGACGTGCGGAACATACTTGGGTGTGGCGAAACCCTCTACCACTATTTAGTCGGGTACCAAAATCC<br>CAGATTCGTGTGCCAGGGTCATCAATGGCTTACAAGGTCTGAAGAGGGGTCTTTATCCACTGGGGACACATGAGGAATCAGTACAGGGCCACAATTGCAAAGTTCTGGCAATAC<br>AACCAGGGACGGACATTCACTGATCTAGAACCTGCTTGAGAGCGGCGATTAAAGTTGGGAACCAGATGAATGACACCCATCATTCACATGTTTGTACGTCCGCGGTTCCCATAGG<br>G |
| LMLv1-T14 | TAATACGACTCACTATAGTTGCAATGGCTGGCGGTAATATTGTTCTGGATATTACCAGCAAGGCCGATAGTTTGAGTTCTTCTACTCAGGCAAGTGATGTTATTACTAATCAAAGAA<br>GTATTGCTACAACGGTTAATTTGCGTGATGGACAGACTCTTTTACTCGGTGGCCTCACTGATTATAAAAACACTTCTCAGGATTCTGGCGTACCGTTCCTGTCTAAAATCCCTTTAA<br>TCGGCCTCCTGTTTAGCTCCCGCTCTGATTCTAACGAGGAAAGCACGTTATACGTGCTCGTCAAAGCAACCATAGTCTGTGAATGGAAGCCTTGTGTTCTTAAAGAGTGAGTTAC<br>CGGTTCCCTATTGAGTACTAAACATCGGCCGCTTTCATATATTGCTCAAGCTCACCTCATTTGAACATGTCCAGCATGTTTGCTGAGATCTGAGCCCTTGGTACGAAGTGCGGTTG<br>ACAATGCATCTAGAGTAGCCTCCATATGGCAGCGAGATATGTATAAATAAAGATAGATTTGTAATCATTTCCGAGTGGCAGGTCGCCAATCACGCACCAGGGTTTGCTCCACCAAA<br>AATGGATATACGACAAATGGAAGGGGGATTTTAGCAATGCCACAATTGTCATGTTTTGTAACCATGTATTAGGAAAAGTGGTAGAACAAGATACCATAAAACCTACAGAGATAGGA<br>AGAATTGCGCTAAAGACTACCAGATAAGTAGTCAAAAATACATACCTGATCTTACATGGTCAAAATAATTGAATAGTACTTAATGAAATATATGCCACCTCATGCACCACCCGATGA<br>GCGGATAAGGGTAAACAAAGAGGTTCCTTTACAATCGGTTTGATCCAGTATATACCAGTTAAAAATAAGGATAAAAATCCAAGGCGGCTACGCCGGGATAAGGAAATGGCTGTAA<br>ACCAGTATGACTCGAAGCAGCATAAAGGAAACGTGTCCAAACCTAGGGAATTAGCGTTATCATGCAAACCAGTAAGGCGATAGCCAATAGCACAATGATGGGAACTAGGATGGAA<br>TGTCGAGTCACTTAGTCCGAAACAGCCCATGAGGTGATACATAAGTTAAGACAGTTAAGGCCGCTGCAGGAGCAATGACTTGTGCTGGGCCAACCAGCGCAATTCAGGCCTTTA<br>CCAATTGCTGCAAGGCCCTTGTCAGACTTATGACATTTTAATACAGTGTTCTCGCAGGCAAAAATCAAGCTTAAGAAGAATATTCTTATAAAGGACACACCAACGGAACGAGTTTG<br>CGTCCTGGTTAAATATTTCTGTCTAGTGAGACACAAAAACATTTAGACTGCCACCAACTCTTTCAGATTGGCAGGTGGGTGGCACGTCCGCCCGGTGCGAGTACAACTGCGCTAC<br>TGCATCAAATACTGAGAAAGTAGAAGTCCGGTATCCATGTAACGCATCCCAACAGAGCCCCTTTTGATCCGGGCTCTACACGTGTACTCGCGTTGCAAGTGGTTCAAGTTCAGTT<br>GCCACTCCATAGGCTCCGGTGAGTAGGGGTAAATCCCAAGGATGTTTTGTCCTTCCACCACAAACTACAGGACGGACATGGGCTACGGTCAAGAGCTCGAACCCTAAGGGATAA<br>CAAGGCCCCATGAGAGTGAAAATTATGGTCCTTCGCCCGGGCAACCATGAGGACAAGTACCTTGTCTAGGTGTAACCTCCGATTGAGGGTTCTTGTATAAGCTGTGTGTCGAACA<br>GTAATGTATGTCGGGGGCAATAGTAGGCTTTGGCAGCAGTAGAGTGTACCTTCATTAATGCCATCAAGCCCTGCCCAAAAGCACACGATATTCGCAGACTTGTCCATGTGCACAT<br>CGCAAGTTTAGGGATTCGTGCATGGTTAAGCGACCTCGCGGAATCAGATATAAGCCAATCCAAGATACACTGGAGTCGCCCTGCGAGTAGTAGGGCGTGTGTGTTAAACTGTGA<br>CGCAGTCATTCCCACTGGATATCGGCGCCGGGTCTCAATAGTGCAAGGCAATCATGCGTACCTCGCGTTTTGCCTGGATCCTCAGACCACACTCACATGAGTACATTTATTCGTT<br>TCATGCATGCTCCTATTTACCTTATGGAACTAAGCTATGCATTGTTGTGACGGCAAACCTTGCAAAGATCATGGAGGGGCACCCTACAGGGTGTTCATAAAGATGACAAGCACTC<br>GACCCCATCTAGGTTACGCTCCCGCATGGGACGTAATGAAAGCGGTATTCAAGTGCCTACAAGAACACGCCGTCCTCCCGTGGACTTATATTAGGAACCAGATTGGAATAAAGG<br>AAATTAAATACTCGGAATTACGGCGTTCAGAAAACCAGACGCGACCAGTCATCAGCCCATTCACCGTTGTCCAGAATCTGCACCCGTAGATGGTTTATTTCTACCGAGCTAGCTTT<br>CTACGTCGTTGAGACAGACCCTTCAAGGGATACTTGCCTCAATGTCTGAAAGGAAACGGGATAGGTGTCCTCTGGTGCAAGTAGATATGGATAGCATTAAACCAACACTGGAAAC<br>ATAACAGAACATCAAAACATGGAGGTCTGAGACCTTGCAGACTTTGACAGCAGTTAATTCAAAATTGATTAACATCAAGGAGAACTCGCCAGCAAGAGACTTGAGCCCTCAAGCC<br>GAGGATTGAATTGTGGAAGAGATAGTGTAGGGTTCAGAGACATATTACACTAAAAAGTCGCAAACGCGCGGGCAATGAGCCGAATGACTTGGACATACTTGTGTTGTGTTGATAA<br>CCCCCAATGCATGACGCTCTGGACTCCACAGGTATAGTGCGCAGACCAGACCGCATCAATAACTTCTGGAATGAGACACGTGTGAGGTGTCTATCCTAGACTATCACCTATGGAA<br>TTTGCGATGCTTATCACAATCTGTGAATAAGATCATTGAACGCTGGCGTTGTTATGCGTTGTCAGGGGAGTGCGAGAAAACGCATGTGGGTGATACCAGGACACAGAGGTTCCG<br>CGAAGGCCACTGGCGCACAGATTTAACCCACCATACATGTGGAACTGAAGCAATGAGCACGCGAGGTCGCACGCTAAAAATCCAGTGAACTCAGTTCTGCTTCTCATGTGCGAA<br>TAGGGCATTGTAGTGAGGCTAAATATCCAGATTGGCATTGTTGTATGGGGGATCTGGAATTAAAGAAGCAGTAATTAAGACTCTGTGTGTGTCTTGTTTACAGATCGCTAGGTCAG<br>CTAACAGACACCTCCAGTAATTGAGAAAAATGGCCAAAAATACAACATGCAAAATGTCGTATGCAAACATCGGACCGACACCAAATGATGAATTAATGATATATTGGAATGTCTAAT<br>CCTACTAACAAGGACTGCTAGATGTTGGGGCATGTTTTCTTTTGTTGAAACAAGGAATCGAAGCCCAGAGCATCGACTTTCATACAATATAGCATCAAGTCAGTGGAACGAACATA<br>GCGATGTAATCGGTTGTGTGTTTCGTTCTACAAACCGGTAGAGCACCCATCCATGACGTGCTGAACATAATTGCCAGTGGCCAAACCCTATACCACCAATTAGACGGGTACCAAA<br>ATCCCAGATTGATGTGCCGTGGTTATGACTGGCTTACAATCTCTGAAGAGGTGTCTTCATCCACGGGGGCCACATGAGGAATCAGTTCAGGGTCGCAACCGCAAAGTTCTGGAA<br>ATACAACCATGGACGGACATTCACTGATCTGGAACCAGCTTGAGAGCGGCCATTATAGTTGGGAATCAGCTGAACGACACCCATCACTCAAATGTTTGTACGTCCGCGTTTCCCA<br>TAGGG |
| LMLv1-T15 | TAATACGACTCACTATAGTTGCAATGGCTGGCGGTAATATTGTTCTGGATATTACCAGCAAGGCCGATAGTTTGAGTTCTTCTACTCAGGCAAGTGATGTTATTACTAATCAAAGAA<br>GTATTGCTACAACGGTTAATTTGCGTGATGGACAGACTCTTTTACTCGGTGGCCTCACTGATTATAAAAACACTTCTCAGGATTCTGGCGTACCGTTCCTGTCTAAAATCCCTTTAA<br>TCGGCCTCCTGTTTAGCTCCCGCTCTGATTCTAACGAGGAAAGCACGTTATACGTGCTCGTCAAAGCAACCATAGTCTGTGAATGGAAGACCTTTGTTCTTATAGAGTGAGTTACC<br>GGCTCCGTATTGATGAGTAAACGTCGGCCGCTTTCTCATATTGCTCAAGCTCACCTCAACTGAACATGTCTAGAATGTTTGTTGAGTTCGGAGCCCTTGGTACGACGTGCAGTTG<br>ACAATGCGTCTAGAGTATCCTCCACAGGGCAGTGAGATCTGTATAATTGAACATGGATCCGTAATGATTTCCGAGTGGCAGGCGGCCAATCACCCATCAGGGTTTGCTCCACCAT<br>ACATGGTTATACGACAAATGGAAGGGGGATTTTAGCAATGCCGCAATTATCACGTATTGTAACCATCTTTTAGGAAAAGAGTGAGAACAAGATACCATAAAACCAACAGAGAGAGG<br>AAGAATTGCGCTACAGACGACCAGATAAGTAGTCAAAAATTCATACTCGATCTTACATTGTAAAAATTATTGCAGAGTACTTGATGAACTAAAGGCCACCTCATGTACTACCTGTTG<br>AGCGGTTAAGTGTAAACAAACGGGTTTCTTTACAATCAGTTTGATCCTGTGTAGACCAGTTGGATACCAGGATAAAAATCCACGGCTGCTACGCCGGGATAAAGAAATGGCGGTA<br>AACCAGTATGACTCGAAGGAGCATTAAGGAAACGCGTCCAAACCTAGGGAATTAGCGTTATCATGCAAACCAATCCTGAGATAGCCAATAGCCCAACGATGGGAACTAGGATGG<br>ACTGTAAAGTCACTTAGTCCCATACACCCCATGACGTGTTACATTAATTAAGACAGTTAAAGCCGCTGCAGGAGCAATAACTACGGCTGGTCCAACCAGCGAAATTGAGGCCTTTA<br>CCAATTGCTGCAAGCCCCTAGGCAGAGTTATGTAATTTTATTACAGTGTTCTCGCGGGCAAAATTCAAGCTTAGGAAGAATACACTTGCAAAAGACAAAGTAACGGAACGAGTTTG<br>CGGCCAGGCCAAATATTTCTGTCCAGTGAGACACAAAAACATTTAGACTGGCACCAACTCTTGCAGAGTGGCGGGGGGGTGGCACGTCGGCCCTATACGAGTACAACTGCGCTA<br>CTTTATCAAATTCTGAGACAGTAGAAATCCGCGGACGATGTAACGCTTTGAAACCGAGCCCCTTTTTATCCGGGGTCTACACGTGTACTCACGTTGCAAGTGATTCAAGTGCAGTT<br>GCCTCTCCATAGGCTCCGGTGCCCAGGGGTAAATCCGAAGGATGTTCTGTCCTTCCCCCACAAACTAGAGGAGGGACATGGGATACGGTAAAGAGCTCGAACCCTAATAGCTAA<br>CAGGGCCCCATGAGTGTGAAGATTATGCTCCTTCGCCCGGGCAAACATGAGGCCAAGCGCCTTGTCTGGGTGTAACCACCGACTGAGGGTGCTTGTATAAACTGTTTGTCAAAA<br>GGTAATGTTTGTCGGGGGCAATAGTAGGCTTTGGCAGCAGTAGAGTGTACCTTCATTAATGCCATCAAGCCCAGCCCAAAAGCACACGATATTGGCAGAGTTCGCCCTCTGAACA<br>TCTCAAGTTTAGGGATTCGTAGATGGTTAAGCGACCTCGCGGAATGAGTTTTAAGCCAATACCGGATAGACTGGAGTGTCTCCGCTAGTAGAAGGGCGTGTGTGTTAAACTGTGA<br>CGCAGTCATTCACACTGGTTATGGGCGCCGCTTCTCAGTCGTGCAAGGCCATCATGCGTACCTCGCGTTTTGCTAGACGCATCAGACAACACTCACATGAGTACATATATTCGTT<br>TCATGCATGGTACTATTTACCTCTTTAAACTAAGCTATGCATTGTTGTGAACGCAAACCTTTCAAAGATCATGGAGGAGCACCCTACACGTTTTTCATAAAGATGACAAGCAATCGA<br>CCCCACCGAGTGTACGCTCCCGCATGGGAAGTTATGAAAGCGGTATTCAAGCACCAACAAGACCACTGCGGCTTCCCGAGGGCTTATATTAGTAAACATATTGCAAGAAAGTAAA<br>TTAAGGACTCGGAATTATGGCATTCAAAAAAGCAGACACGACCAGTCATCAGCCCATTCACCGTTGTCCAGAATGTGCACCCGTAGATGTTTTATTTCAACCGAACTAGATTTCTA<br>CGTGGTGGAAACAGACCCTTCAAGGGATAGGCGCCTCAATGTCGGAAAGGAAAAGGGATAGGTGTCATCTGGTGACAGTAGATAAGGATTGCATCAAACCAACTCTGGAAACAT<br>AACAGAACACCAAAACTTGGAGGTCTGTGACCTTGCAGACTTTGCCAGCAATTAATCAAAGACTGATTAACTTCAAAGAAAACTGGCCAGCAACATGCTTGAGCCCTCAGGCCGA<br>GGATTGAATTGGGGAAGGGATAGTGCACGTTTCAGAGACATATTACACTAAAAAGTCTCAAGCGAGAGTGCTATGAGCAGAATGACTTGGACATACTTGTGTTGTGTTGATGATG<br>CCCAATGCATGTCAGTTTGGACTCCACAGGTATAGTGCGCAGACCCGACCGCATCAATAACTTCTGGAATGAGATACGTGCGAGGTGTGTATCCTAGACCATCAACTATAGAATT<br>TGCGATGCTTGGCACACTCTGTGTAATAGAACATTGAACCCTGGCGTCGTTATGCGTTGTCAGGGGACTGCCAGAAAACGCATGTGGTTGATACCAGGACACGGATCTTCCGCG<br>AAGGCCTCTGGCTCACAGATTTACCACACCATACCTATGGAAGTCCAGCAATGAGGAAGCGAGGTTGCACGCCAAAAATTCAGTGTACACAGTTCTGGTTCTCATGTGCGAATGG<br>GGCATTGTAGTGAGGCTTATTATGCAAATTGGCATTGTTGTATGGGGGATCTGGAGGTAAATTAGAAGTAATTAGGACTCTGTGGGTGTCTTGCATACCGATCCCCAGGGTAGTT<br>AACAGACACCTCCAGTAATTGAGAAAAATGCCCCGAAACACAAATTGCAAAATGTCCTATGCAATCACCGGACCCACACCAAAAGATGAGTTAATGATATATTGGAATGTCTAATC<br>TTACTAACAAGGACTGCCAGATGTTGGGGCATGTGTTCTTTTGTTGAAAATAGCAATCGAAGTCCACAGCTTTGACTTTAATACAATACAGTATCCAGTCAGTTGATCGAACATAGC<br>GATTTAATGGGTTGTGTGTTTGGTTCCACACACCGGTAGAGGATCCATCCATGACGTGCGGAGCAGAACTGGGAGCGGCCATACCCTCTACCACCAATTAGTCGGGTACCAAAA<br>TCCCAGATTAAGGTGCCGGGGACATCACTGCCTTAAAAGGTCTAAAGAGGTGTCTTTATCCACTGGGGACACGTGAGGAATCACTACAGGGCCGCAATGGCAAAGTTCTGGAAA<br>TACAACCAGGACCGGACATTCCCTGATCTAGAACCAGCTTGAGAGCGGCGATTTTAGTTGGGAACCAGCTGAACGACACCCATCATTCAAATGTTTGTACGACCGCGGTTTCCAC<br>AGGG |
| LMLv1-T16 | TAATACGACTCACTATAGTTGCAATGGCTGGCGGTAATATTGTTCTGGATATTACCAGCAAGGCCGATAGTTTGAGTTCTTCTACTCAGGCAAGTGATGTTATTACTAATCAAAGAA<br>GTATTGCTACAACGGTTAATTTGCGTGATGGACAGACTCTTTTACTCGGTGGCCTCACTGATTATAAAAACACTTCTCAGGATTCTGGCGTACCGTTCCTGTCTAAAATCCCTTTAA<br>TCGGCCTCCTGTTTAGCTCCCGCTCTGATTCTAACGAGGAAAGCACGTTATACGTGCTCGTCAAAGCAACCATAGTCTGCGAATGGAGGACCTATGTTCTTATAGAGTGAGTGAG<br>CGGTTCCCTATTGAGTATTAAACATCGGGCGCTTTCTTATATTGCTTAAGCTCACCTCAATTGAACATGTCTAGCCTGTTTGCTGAGTTCGGAGCCCTTGGTACGTCTTGCAGTTG<br>ACTATGCATCTCGAGTAGCCTCCATATGGCAGTGAGTTATGTATAATTAAACATAGATTTGTAATGATTTCCGAGGGGCAGGTGGGCAATCATCCACCAGGGTTTGCTCGAACATA<br>CATGGGAATACGACAAGTGGAAGCGGGATTTTATCCATGTCACAATTGTCATGTATTGTAACCATGTATTAGGAAACGTGCGAGAACAAGATACCATAAAACGAACAGAGAGAGG<br>ACAAATTGCGCTACAGACTACAAGATAAGGAGTCTAAAATACATACTCGATCTTACATGATCATAATTATTGAATAGTACTTAATGAAAAAAATGCCACCCCATGTATCACCTGATGA<br>GCGGTTAAGTGTAAACAAACACGTTTCTTTCCAGTCATATTGATCCAGTATAAACCAGTTGAATACAAGTATAAAAATCCCAGGCTGCCACGCCGGGACAAGGAAATGGCTGTAAA<br>TCGGTATGACGCGAAGCAGCATTACGGAAACGCGTCCAAACCTAGGCAATTAGTGTTATCATGCAAAACAATACTGCCATAGCCAATCGCCCAATGCTGGGAACGAGGATGGAA<br>TGACAAGCCACTTAGTCACAAAGACCCCAGGATGTGTTACGTTAGTTAAGACAGTTAAGGCCGGTCCAGGAGCAATGACTACTGCTCGTCCAACCAGCGCAATTGAGGCCTTTAC<br>CAATTTCGGCAAGGCCCTTGTCAGAGTTACGTAATTTGAATACAGTGTTATCGAAGGCAAAATTCAAGCTTAAGAAGAATTTTCTTGCAAAAGACACAGTAACGCAACGAGTTTGC<br>GGCCTGGCGAAATAATTGTGTCCAGTGAGACTCCAAAACAATTAGACTGGCACCAACTCTTGCAGATTGGCGGGTCGGTAGCACGTCCGCCCGATGCGAGTACCACTGCGCTAC<br>TTAAACAAATTCTGAGACAGTAGAAATCCGGGATCCGTGTAACGCATCCCAACCGAGCCCCTTTTTATCCGGGCTCTAAATGTGTATTTACTTTGCAAGCGGTACAAGTTCAGTTG<br>CCACTTCATAAGCTCCGGTGCCTAGGGGTAGATCCCAAGGATCTCTTGTCCTTCACCCACTAACTAGAGGTGGGACATGGGCTACGGTCAAGAGCTCGAAGCATAAGAGGTAAC<br>AGGGCCCCATGAGAGCGAAAATTCTGCTCCTTCGCCCGGGCAAACAAGAGGACAAGTTCCTTGTCTGGGTGTCACCACCGATTGAGGGTGCTTGTATAAACTGTTCGTCAAAAA<br>GTAATGTATGTCGGGGGCAATAGTAGGCTTGGGCAGCAGTTGAGTTTACCTTCATGAGTGCCATCAAGCCCTGCCCAAAAGCACACGATATTGGCAGAGCTCGCCCTCTGCACA<br>TCTCAAGTTTAGGCATTCGTACAGGATTAAGCGACCTCGCGGAATGAGGGATAAGCCAATCCAAGATAGAGTGGTGTGGCCCCGCCAGTAGTAGGTCGTGTGTTTTAAACTGTG<br>ACGCAGATATTCCCACTCGATATGGGCGCCGATTCTGAATGGTGCAAGGAAATCAAGCGTACCTCGCCATTCGCTTGAAGCATCAGACCACACAGACATGACTGCATTTATTCGT<br>TTCAAGCATGCTCCTATTTACCTTTTGAAACTAAGCTATGTATTATTGTGACTGCGAACCGTGCAATAAGCATGGAAGAGCACCCTACACGATTTTCGTAAAGATGACTAGCAATCG<br>ACCCCACCTAGGTTACGCTCCCGCAAGAGAAGTAAAGAAATCGGTATTCATGCACCAACAAGAACACTTCGTCTTCCCGAGGACTTATATTAGGAAACATATTGCAATAAAGTAAA |

| | |
|---|---|
| | TTAAGGAAACGGAATTTTGGCATTCAGAAAACCAGACATGACCAGTCACCAACCCATTCAGCGTTGTCCAGAATGTGCACCCGTAGATGGTTTAGTTCACCCGACCTAGAGTTCT<br>ACGTGGTGGAAACAGACCCTTCACGGGAAAGTCGCCTCAATGTCTGAATGGCAAAGAGATAGGTGTCCTCTGGTGACAGTAGATATGGATAGCATTAACGAAACTCAGCAAACAT<br>AACAAAACACCAAAACATGGAGGGCTGAGACCCTGCAGACTGGGCCAGCAATTAATCAAAAACTGATAAACCTCAAGGAGAACTGGGCAGCAAGATGCTTGAGGCCGCAAGGC<br>GGGGATTGAATTGTGGAATAGATAGTGTAGGGTTCAGAAACATATTACACTAAAAAGTCGTAAACGAGCGGGCTACGAGCCGAATGACTTGGACATACTGGTGTTGTGTTGATGA<br>TCTCCATTGCATGACAGTTGGGACTCCACAGGTATAGTCCGCAGACCCGACCGCATCAATAACTCCTGGAATGAGACACGTGTGAGGTGTGTATCCTAGACTATCTCCTATGGAA<br>TATGCGATGCTTGCCACCATCTGCGAAAAAAAAAATTGAACCCTGGCGTCGTTATTCGTTGTCAGGGGAGGGCCAGAAAACGCATATGGTTGATACCGGGACTCAGACTTTCCGC<br>GAAGGCCGATGGCTCATTGATGTACCACACCATACATGTGGATCTGCAGCAATGAGGACGCGAGGCTGCACGCTAAAAATCCATTGAACCCAGTGCAGGTTCTCAAATGCGAAT<br>AGGGCATTGTAGTGAGGCTTATTTTGAAAATTGCCAATGTTGTATGGGGGATCTGGAATTAAATTAGAAGTAATTAAGACTCTGTGGGTGTCTTTTTAACTGATCCCTAGGTTAGTA<br>ATCACACACCTCCAGTACTGGAGAAAACTGCCACAAAATACATCTTGCAAATTGTCATATGCAATAACCGTACCGACTTCAGATGATGAATTAATGATATAGTGGAATGTCTAATCT<br>TACTAACGAGGCCTGCCAGATGTTGGGGCATGTTTTCTTTTGATGAAAAAAGGAGTCGAAGTCCAGAGCTTCGACTATCTTACAATACAGCATCCAGTCAGTGGCACGAGCATAG<br>TGATGTAATCGGTTGTGATCTTGGTTCTACACACCAGTAGGGGATCCATCCATGACGTGCTGAACACGATTGGGAGTGCGCAAACCCTCAACTACCGATTAGACGGGTACCAAAA<br>TCACAGATTGATCTGCCGGGGTCATCACTCGCTTACAAGGTATGAAGAGGTGTCTTTATCTAGTGGGGACACATGAGGAATCAGTACACGGCCGCAATGGCAAAGTTCTGGAAAT<br>ACAACCAGGGACGGACATTCACTGATCTAGATCCGACTTGAGAGCGGCGATTATAGTTGGGTACCAGCTGAACGACACCCATCATACAAATGTTTTTACGTCCGCGGTTCCTATA<br>GGG |
| LMLv1-T17 | TAATACGACTCACTATAGTTGCAATGGCTGGCGGTAATATTGTTCTGGATATTACCAGCAAGGCCGATAGTTTGAGTTCTTCTACTCAGGCAAGTGATGTTATTACTAATCAAAGAA<br>GTATTGCTACAACGGTTAATTTGCGTGATGGACAGACTCTTTTACTCGGTGGCCTCACTGATTATAAAAACACTTCTCAGGATTCTGGCGTACCGTTCCTGTCTAAAATCCCTTTAA<br>TCGGCCTCCTGTTTAGCTCCCGCTCTGATTCTAACGAGGAAAGCACGTTATACGTGCTCGTCAAAGCAACCATAGTCTGTGAATGGAAGACATTTGTTCTTATCGAGTGAGTTAGC<br>GCTTCCCTATTGAGTAGTAAACAGCGGCCGCTTTCCTATATTGCTCAAGCTCACCTCAATTGAACTTATCTAGCATGTTTGCTGAGTTCGGAGCCCTTGGTACGACGCGCTGATGA<br>TTATCCATCTAGTGTTTCCTCCACATAGCAGTGAGATATGTATAATTAAACATGGATTTGTAATGCTCTCCGAGTGGCAGGTGGCCGATGATCCATCAGGGTTTGTTCCACTATACA<br>TAGGTATACGACAAATGGAAGGGGGATTTTAACAATGCCACAAATGTCATGTATTGTAACCATTTATTAGGAAAAGTGGGACAACAAGATACCATAAAAGCAACAGAGAGAGGAG<br>GAATTGCGCTACAGACTACCAGATAAGTAGACAAAAATAGATACTCGATATTTCTTGCTCAAAATTACTTAATCGTTCTTAATGAAATAAATGCCACCTCATGTACCACGGGATGAG<br>CGGTTAAGTGTAAATTAAGAGGTTACTTTACAATCAGGTTGATCCAGTATGCACCAGTTGCATACAAGGATAGACATCCAAGGCTGCTACGCCGGGATAAGGAAATGGGTGTGAA<br>ACAGTATGACTCGAAGCAGCATTAAGGAAACGCTTCCAAACCTAGGGAATTAGCGTTATCATGCAAACCAATACTGCGATAGCACAAAGCCTAAAGATGGGAACTAGGATGGAAT<br>GTCAAGTCACTTAGTCCCAAACACCCCATGAGGTGTTACACTAGTTAAGACAGTTAGGGATGCTGCAGGAGCAATGATTACAGCTAGTCCATCCAGCGCAATTGAAGCCTGTACC<br>AATTGCTGCAAGGCCCTTGTCAGAGGTATTTTATTTTAATACAGTGTTCTCGCTGGGAAAACTCACGCTTCAGAAGAATATTCTTGCTCAAGACGCAGTAACGGAACGAGTTTGCG<br>GCCTGGCTTAATGATTCTGTCCAGTTAGACACAAAAACATTTAGACTGGCACCAACTCTTGCAGATTGGCGGGTGGGTGGCACGTCCGACCTATGCGAGTACAACTGGGCTCCTT<br>TATCAAATTCTGAGACAGTGGAAATCCGGGCTCCATCTAAAGCATCCCCACCGAGCCCCTTGTTATCCGGGCTCTACACGTGTACGCACGTTGCAAGTGATTCAAGTGCTGTTGC<br>CACTCTATAGGCTGCGGTGCCTAAGGGTAAATCCCAAAGATGTTTTGTCCTTCCCCCACAAACTAGCGGAACGACATGGGCTACGTTCAAGAGCTCGGACCCTAAGAGGTACCA<br>GGGCCCCATGAGAGTGAAAATTATGCTCCTTCGTCCGCGGAAACATTAGGACAAGTGCCTTGTCTGGGTGTAACCACCGACTCAAGGTGCTTGTATAAACTATTTGTCAAAAAGT<br>AATGTATGTCGGGGGCAACAGTAGGCTTTGGCAGCAGTAGAGAGCACCTTGATTAATGCCTTCAAGGCCTGCCCAAAAGGACAGGATATTGGCAGACATCGCCATCTGCCCATT<br>TCAAGTTAAGGGATTCATACATCGGTAAGTGACCTCGCGGAATGAAGTATCAGCGAATCCAAGATAGACTGGAGTGGCCCCGCCAGTAGTAGGGCGTGTGTGTTAAACTGTGCC<br>GCAGGGATTCACAATAGAAATGGGCGCCGGTTCTCAATAGTGCAATGCAATCATGCGTACCTCGGGTTTTGCTTGAAGCATCAGACCACACTCACATGAGTACATTTACTGGTTT<br>CATGTATGCTCCTATTTACCTATTTGAACTAAGCTATGCATTGATGGGTCTGCAAACCTTGCAAAGATCATAGAGGAGCACTCTAAACGGTTTTCATAAAGATTACAAGCAATCTAC<br>CCCAACTAGGTTACGCACCCGCAGGGGAAGTAATGGTAGCGGTATTCAAGCACCAACAAGAACACTCCGTCTTCCCGAGCACTTTTATTGGGAAACATATTGCAATAAAGTAAAT<br>TATGGACTCGGTAATATGGTAATCAGACAACCAGACACTACCAGTCATCAGCCCATTCACCGTTGTCCAGAATCAGCACCCGTAGATGGTTTAGTTCAACCGAGCTAGATTTCTAC<br>GTGCTGGAAACAGACCCTTCAAGGGATAGTGGCCTCAATGTCAGAGAGGAAAAGGGATAGGTGTCCACTAATGACAGTAGACATGGATAGCATCGAACCAACCCTGGAAACATC<br>ACAGAACATCAAAACATGGAGGCCTGCGACCTTGCACACTGTGCCAGCATTTTATCACAAACTGATTAACTTCAAGGACAACTGGCCAGCAAGATGCTTGAGCCCTCAAGCCGAG<br>GATTGAATTGGGGAATAGATAGTGTAGGGTTCAGAGACATATTACACTAAAAAGTCTCAAACCAGAGCGCTATGAGCCGAATGATTTGGGCATACCTGTATGGTGTTGATCATCCC<br>CAATGCATGACAGTTTGGACTCCAGACGTATAGTGCACAGACCCAACCGCATCAATTACTTCTTGAATGACACACGTGTGAGGTGTGTATCCTAGACTCTCTCCTATGGAATTTGC<br>GATGCTGCGCACAATCTCTAAAAAAGAACTTTGAACCCTGGCGGCGTTATGCGTTGGGAGGGGAGTGCCAGAAAACGCATGTGGTTGATACCAGGACACAGAGATTCTGCGAAG<br>CCCACTGGCTCACTGATTGACCACACCATACATTTGGAACTGCAGCAATGACGACGCGAGGTTGCACGCTAAAAAACCAATGAACCCAGTACTGGATCTCAAGTGCGAATAGGG<br>CATTATAGGGCGGCTTATTATGTAAATTGGCATTGTTGTATGTGCGATCTGGAATTAAATTAGAAGTAATTAAGACTCTGGGGGTGTCTTGTTTACGGATCCCAAGATTAGTTAACA<br>GACACCTCAAGTAATTGAGAAAAATGCCCCAAAATACAACTTGCAAAATGTCATATGCAATCACCGGACCGAGATGAAATGATGAATTAATGATATATTGGAATGTCTAATTTTACT<br>AACAAGGACTAGCAGATGTTGGGGCATTTTTGCTTTTGTTAAAAAAATGAATGTAAGCCCTGAGCTTCGACTTTCAGACAATACAGCATCCAGTCAATGGAGCGAACAAAGCGAAG<br>TAATCGGTTGTATGGTTGGTTCTACACACCGGTAGAGGATGCATCCATGACGTGCGGAACATAATTGGGAGTGGCCAAACCCTAAACCACCAATTAGTCGGGTACGCAAATGCCA<br>GATTGATGTGCCGGGGTCAGCACTGGCTTACAAGGTCTGAAGAGGGATCTTTATCCACTGGGGACACATGAGGAATTAGTACAGCTCCGCAATCGCTAAGTTCTGGTAATAGAA<br>CCTGGGACGGACCTTCACTGATCTAGAACCAGCTTGAGAGCCGCGTTTATAGTTGGGAACCAGCTGAACCACACCTATCATTCCAATGTTTGTACGGCCGGGGTCCCCATAGGG |
| LMLv1-T18 | TAATACGACTCACTATAGTTGCAATGGCTGGCGGTAATATTGTTCTGGATATTACCAGCAAGGCCGATAGTTTGAGTTCTTCTACTCAGGCAAGTGATGTTATTACTAATCAAAGAA<br>GTATTGCTACAACGGTTAATTTGCGTGATGGACAGACTCTTTTACTCGGTGGCCTCACTGATTATAAAAACACTTCTCAGGATTCTGGCGTACCGTTCCTGTCTAAAATCCCTTTAA<br>TCGGCCTCCTGTTTAGCTCCCGCTCTGATTCTAACGAGGAAAGCACGTTATACGTGCTCGTCAAAGCAACCATAGTCTGTGAATGGAAGACCTTTGGTCTTAAACAGAGAGTTAG<br>CGGTTCCCTATTGGGTATTAAACATCGGCCGTTTTGTTATATTGCTCAGGCTCACCTCAATTACACATGTCTAGTATGTTGGCTGAGTTCGGAGCCCTTGGTACGTAGTGCAGTTG<br>ACAATGCATCGAGGGTAGCCTCCTCATGGCAGAGAGATATGTATAATTCAACATGGATTTGTAATGCTTTCCGAGTTGCAGGAGGCCAATCACCCATCAGGGTTTGTTCCACAATA<br>CATGGGTATAAGACGAATGGAAGGGGTATTTTAGCAATGCCACAATTGTCATGTAATGTAACCCTGTATTAGGAAAAGTGGGAGACCAAGATACCATCAAACCAACAGAGAGAGG<br>AAGAACTGTACTACAGTCTACCAGATAAGTAGACAGAAATACATTCTCGATGTTACATCGTCACATTTATTGAATAGTACTTATTGAAATAAATGCCACCTCATGGAGCACCTGATG<br>ATCGGTTAAGTGTTAACTAACAGGTTTCTTTACAATCAGTTTGATCCAGTATAAACCAGTTGAATACATGGATACAAATCTAAGGCCGCTACGCCGGGATAAGGAAATGGCTGTAA<br>TCCAGCATGACTCGGAGCAGCATTAAGGAAACGCGTCCCAACCTAGCGAATTAGCGTTATCATGCAAACCAATACTCCGATAGCCATTAGCCCAATGATGGGACCTAGGATGGAA<br>TGTCAAGTCACTTAGTCCCGAACACCCCATGAGGTGTTACATTAGTTTAGACAGTTATGGGCGCTGCACGATCAATGACTACTGCTGGTCCAACCAGCGCAATTGAGGCCTTTAC<br>CAATAGCTGCAAGGGCATTGTCAGAGATATGTCATTTTTATACAGTGTTCTCCCAGGCAAAATTCAAGTTTAAGAAGACTATTCTCGCAAAAGACACAGTATCGGAACGAGTTGGC<br>AGCGCGGCTAAATAATTCTGTCGTGTGATGCACAAAAACATTTAGACTGGCACCAACTCTTGCTGATTGGCGGGTGGGTGGGCTGTCCGCCCTATGCGAGTACAACTGTGCTAC<br>TTCATTAAATTCTGAGACAGTAGGAATCCGGGAACCATATAACGCATGCCAACCGAGCCACATTTAACCAGGGCTCTACACGTGAACTCACGTTGCAAGTTCTTCAAGTTCAGTTG<br>CCACTCTATAGGCTCCGGTTCCGAGTGGTAAATCCCAAGGATGTTTTGTGCTTCCCCTACAAACTAGAGGAGGGACATGGGCTACGGTCAAGAGCTCGAACCCTAAGAGGTAAC<br>AGAGCCCCATGAGAGTGAAAATTATGCTCCCTCGCCCGGGCTAACATGAGGACAAGTGCCTGGTCTGGGTATAACCACCGACGCAGGTTGATTGTATAAACTCTGTGTCAAGAA<br>GTAATTTATCTCGGGGTCAATACTCGGCTTTGGCAGCAGTTGAGTGTCCCTGCATTAATGCCATCAAGCCCTGCCCAAAAGCACGCGATATTGGCAGAGTTCGCCATGTGCACAT<br>CTCTAGTTTAGGGATTCGTACATGGTTAAGCGACCTCGGGGAATGAGGTGTAAGCCAATCCCAGATAGACAGGAGTGGCCCCGCCAGTAGTAGGGAGTGTGTCTTAAACTGTGA<br>CGCAGTGATTCCCAATGGAAGTGGGCGTCGGTTCTCAATAGTGCTAGGCAATCATGTGTACCTCTCGTTTTGCTTGAAGCATCATACCACACTCACATGAGAACATTTATTCGTTT<br>CATGCATGCTCGTATTTACCTTTTGGAACTAGGCTATGCATTGGTGTGACTGAAAACCTTGCAAAGACCTTGGAGGAGCACGCTACACGGTTTTCATAAAGAGGACAAGGCATCG<br>ACCACACCTTGGTTACGCTCTCGCAAGGGAAGCAATGAAAGCGGCATACAAGCACCAACAAGCACACTCCGTCTTCCCTAGGACTTATATTAGGAAACATATTGCAATAAAGTAA<br>ATTAAGGACTCGGAATAATGGGATTCAGGCAACCAGACACGACCGGGGATCAGCCCAGGCACCGTTGTCCAGAATCTGCACCCGTAGATGGTTTAGTTCAACCGAGCTAGATTT<br>TTACGTGTTGGAATCAGACCGTTCAAGGATTAGTCGCCTCAATGCCTGACAGGTACAGGGATAGGTGTCCGCTGCTGACAGGAGATATGGATAGCATCAAACCAACTCTGGAAC<br>CATAACAGAACACCAAAACATGGAGGTCTGAGACCTTGCAGAGTGTGCCAGCAATTATTCAAAAACTGATTAACTTCAAGGAGAACTCGCCAGCAAGCTGCTTGAGACCTCAAGC<br>CGAGGTTTGAATTGTGGAATAGATAGTGCAGTGTTCAGACACATATAACACTAAAAAGTCGCAAACGAGCGGGCTATGAGCCAGATACCTTGGACATACTTATGTTGAGTTGATGA<br>TCCCCAATGCATGACAGTTTGGACTCCACGGGTATAGCGCGCAGACACGACCGCATCACTAGCTTCTGGAATGAGACACGTGTGAGGTGTTTATCCTAGACTATCACCTATGGAA<br>TTTGCGATGCCTGGCGCAATTTGTGAAAAAGAACGTTGAGCCCTGGCGTCGTTATGCGTTGCCAGGGGAGTGCCAGTAAACGCATGTGGTTGATACCAGGAAAGTTAGCTTCCG<br>CGAAGGCCACTGGCTCACTGACTTACTACACCATGCATTTTGAACTGCAGCAGTGAGGACGCGAGGTTGCCCCCTAAAAATCCAGCGAACCCAGTTCTGGTTCTCATGCGCGAA<br>TAGGGCGTAGTATTGAGGCTTATTATGCAAATTGGTGTTGTTGTATGGGCGATCTGGAATTAAATTAGAAGTAATTAACACTCTGTGGGTGTCTTGTTTACTGGTCCCTAGGATAGT<br>CAACATACACCTCCAGTAATGGAAACAAATTCCCCAAAAGCCAACTTGCAAAATGACATATGCAAAGACCGGACCGACACCAAATGATGAATTAGAGATATATTGAAATGTCTAAT<br>CTTACTAACAAGGACTGCCAGATGTTCGGGCATGCTTTCTTTTGTTGAACATAGGAATCGAAGTCCAGAGGTTCGACTTTCATACAATACAGCAGCCAGTCAGTGGAACGAACATA<br>GCGATGTAATCGGTTGTGTGTTAGGATCTACACTCCGGTAGAGGATCCATCAATGACGTGCGCAATTTAATTAGGAGTGGCCAGTCCCTCTTCCACCCATTAGACGGGTACCAAA<br>ATCCCAGATTGATGTGCCGGTGTCATACCGGGCATAAGAGGTCTGAAGAGGTGTCTTTATCCACTGGGAACACATAAGGAATCAGTACAGGGCCGCAATCGCCAAGTTCTGGAA<br>ATTCAACCAGGAACGGACATTCACTGATCTAGAACCAGCTTGTGAGCGGCGTTTATAGTTGGGAACCAGCTGAACTACACCCATCATTCAAAGGCTTGTACGTCCGCGGTTCCCA<br>TAGGG |
| LMLv1-T19 | TAATACGACTCACTATAGTTGCAATGGCTGGCGGTAATATTGTTCTGGATATTACCAGCAAGGCCGATAGTTTGAGTTCTTCTACTCAGGCAAGTGATGTTATTACTAATCAAAGAA<br>GTATTGCTACAACGGTTAATTTGCGTGATGGACAGACTCTTTTACTCGGTGGCCTCACTGATTATAAAAACACTTCTCAGGATTCTGGCGTACCGTTCCTGTCTAAAATCCCTTTAA<br>TCGGCCTCCTGTTTAGCTCCCGCTCTGATTCTAACGAGGAAAGCACGTTATACGTGCTCGTCAAAGCAACCATAGTCTGTGAATGGAAGACCTTTGTTCTTAAAGAGTGATTTGGG<br>CGTTCCCTATTGAGTAGTAAACATCGGCCGCTTTCTTAGATTGCTCAAGCTCACCACAATTGAACATGTCTGGCATGTTTGCCGAGTTCTGAGCCCTTGGTAAGACGTGCAATTGA<br>CAATGCGTCTAGAGTAGCCTCCACATGGCAGTGCGATATGAATAATTCAACATGGATTTGTAAGGATTCCAGAGTGGCAGGTGGTAAATCACCCATCAGGCTTCGCTCCACCGTA<br>CATGGATATACGACACACGGAAGCGGTATCTTAGCAATAGCACAATTGTCAGGTATTCTAACCATATATGAGAAAAAGTGGGATAACAAGATTGAATAAAACCAACAGAGAGAAGA<br>AGGATTGCGCTACAGATTACCAGATAAGTCGTCAAAAATTCTTACTCGATCTTACATGGTCAAAATTTTTGAATAGTACTTAATGAATTAAATGCCTCCTCATGAACCACCTGATGA<br>GCGGTTAAGTGTAAACAAATAGGTCTCTTTACAACCGGTTCGATCCAGTATAAACCATTTGAATACAAGGATAGAAATCCAAGGCTGATACGCCGAGATCAGGACCGGGCTCTAA<br>TCCAGCATGACTCGAAGCAGCATTAAGGAAACGCGTCCAAACCTAGGCAATTAGCGTGAGAATGCAAACCTATACTGCCATAGCGAATATACCAATGAAGGGAACTAGGATCCAT<br>TGTCAAGTCACGTAGTCCCATACTCCCCATGAGGTGTTACATTCGGTAAGATATTTAAGTCCGCTGCACGAGCAATGACTCCTGCTGGTGCAACCAGCGCAATTGAGTCCTTTAC<br>CAATTGTTGCAAGGCCCTTGTCAGAGTTATGTCAGTTTTATACAGTGTTCTCGCACGCATAAATCAAGCTTAAGAAGTATATTCTTGCAAAAGACACGGTAACGGAACGAGTTTGC<br>GGCCTCGCTATATAATTCTGACCAGTGACACGCAAGAACCTTTAGGCTGGCACCAACTCTTGCAGATTGGCGGGTGGGTGTCACGTCCGGACTATGCGAGTACACCTGCTCTAT<br>TACATCAAATTCAGAGACAGTAGAAAACCGGGATCCATGTAACGCATCTCAACCCAACCCCTTTTTATCCGGGCTATACAGCTCTACACACGTTGCAAGTGATTCAAGTTCAGTTG<br>CCATGGCAGAGGCTCCGGTGCCTAGGGGTAAATCCCAAGGATGGTTTGTCCTTGCCCCACAAACTAGAGGAGGGACTTGGGCTACGGTCAAGAGCTCGAACCCTAATAGGGAT<br>CAGGGCGCCATGAGAGAGACAATTATGCTCATTCGCCCGGGCAAACGTGAGGACAATTGCCTTGTCGGGGCGTAAGCACCGACTGACGGTGCTTTTATACACTGTTTGTTAAAA<br>AGTCATGTATGTCGGGGGCAATAGCAGGCTCTGGCAGCAGTAGAGTGTACCTTCATGAATGCTATCAAGCCCTGCCCAAAAGCACACGATTTTGGCAGAGTTCGCCATCTGCAC<br>ATCACCAGTTCAGGGATTCGTATATGGTTAAGTGACCTCGCGGAATGAGGTATAAACCAATCCAAGATGGACTGGAAGGGCCCCGCCAGGAGTATGGCGTCTGGGCGAAACTGT<br>GATGCAGTGATTCCCACTGGATATGGGCGCCGGTCCTCAGTGTTACAAGGCAATCATGCGTACCTCGCGTTTGGCTGGGAGCATCAGAACAGACGCACATGAGCACATTTATTC<br>GTTTCGCCCATGCTCCTTATTAGCTTTTGGAACTAAGCTATGCAATGTTGTGACTGAATACTTTGCAAAATTCCTAGAGGAGCACCCTAAACGGTTAGTATAAAGATGACAAGCAAT<br>CGACCCCACCTTGGTTACGCTCCCGCATCCGAAGTAATGAAAGCGGTATTCAAGCACCAAGAAAAACAGTCAGTCTTCCCGAGGAATGACATTAGGAAACATATTGCAATAAAGT<br>AAATTAAGGGATCGGAATTATGGCATTCAGAAAACCAGACACGACCAGTCATCAGCCCATTCACCGTAGCCCAGAAACTGCACCCGCAGATGGTTTAGTCCAACCGTGCTAGATT<br>TCGACGTGGTGAATACAGACCCTGCGAGGGATAGTCGCCTCAATGTCTGAAAGGCAGAGGGATAGGTGTCCTCTGGTGACACTAGATATGGATGGCGTCAAACCAACTTTGGAG<br>ACATAACACAAAACCAAAACATGGTTGTCTGAGACCTTGCAGGCTGTGCCAGCAATTGATCAAAAAATGATTAACTTCAAGGAGAAGTGACCAGCAAGAGGCTTGAGACCTCAAG<br>ACGCGGATTGCATAGTGGAATACATAGTGTAGGGTTCAGAGACATATTACACTGAAAAGTCGCAATCGAGCGGGCTATGAACCGAATGACTTTGAAATAATTGTGTCGTGTTCAA<br>GATCCCCTATGCATGACATTTCGCACTCCACAGGTATATTGCGCAAACCCGACCGCATGAATAACATCTGGAATGAGGCACGGGTGAGGGGTGTATCCTACACTATCATCTATGG<br>AATTCGCGAAGCTTGGCCCAATCTCTGAAAAAGAACGTTGAACCCTGGCGTCGTGATGAGTTGCCAGGGGAGGGCCAGAAAATGCATGTGGCTGATACCATGATACAGAGTTTC<br>CGCGAAGGCCACTGGCTCACTGATTTACCACAGCATACATCTGGAACTGCAGCAATGAGGACGCGAGTTTACGCGCTAAAAATCCCGTGAACCCAGTTCTGTTTCTCACGTGCG<br>AATAGGGCATTCCATTGATGCTTATGATCCAAATTGGCATTGATGTATGGGGGATTTGGAATTAAATTAGTATTAATTAAGACTCTGTGGCTTGCTTGCTTACCGATCCCTAGGTTT |

| | |
|---|---|
| | GGTAACACACACCTCCAGTAATCGAGAAGTATGCCCCCAAATACAACTTGCAAAAAGTCATGTGCAATCACCGGACCGACACCAAATGATGAATCAATGATATATGGGAATGTCTA<br>ATTTTACTCCGAAGGACTGCCAGATGTTGGGGCTTGTTTTCTTTTGTTGAAAAAAGGAATCCAAGCCCAGAGCTTCGACTTTCATACAACACAGCGTCCAGTCAGTGGAACGAAGA<br>TAGCGATGTGATCGGTTGCGTTTTTGGTTCTACAAACCGGTAGAGGATCAAGCCATGATGTGCGGAACATAATAGGGAGTGGCCTAACCCTCTACTACCAATGAGACGGGTACCA<br>TAATCGCAGATTGATGTGCCGGGGTCCTGACTGGCTTACAAGGTCTGGAGCGGTGTCTTTGTCCGCTGGGGACACATGATGAATCAGTACAGGTCGACAATCGCAAAGCCCTGG<br>AATTACAACCACGAACGGAAATTCACTGATATAGAAACAGCTAGAGAGCGGCAATTATAGTGGGGAACCAGCTGAACGACACCCATCATTCAAATGTTTGTACGTCCGCGGTTCC<br>CGTAGGT |
| LMLv1-T20 | TAATACGACTCACTATAGTTGCAATGGCTGGCGGTAATATTGTTCTGGATATTACCAGCAAGGCCGATAGTTTGAGTTCTTCTACTCAGGCAAGTGATGTTATTACTAATCAAAGAA<br>GTATTGCTACAACGGTTAATTTGCGTGATGGACAGACTCTTTTACTCGGTGGCCTCACTGATTATAAAAACACTTCTCAGGATTCTGGCGTACCGTTCCTGTCTAAAATCCCTTTAA<br>TCGGCCTCCTGTTTAGCTCCCGCTCTGATTCTAACGAGGAAAGCACGTTATACGTGCTCGTCAAAGCAACCATAGTCTGTGACTGGAAAACCGTTGTTCTTACAGAGTGAGTTAG<br>CGGTTCCCTATTGAGTACTAAACATCGGCCGCTTTCGTATTTTGATCAAGCTCACCGCGATTGAACATGTCTAGCATGTTTGATGGGTTCCGAGCCCTGGGTACGACGTGCAGTT<br>GAAAATGCATCTAGAGTAGCCGCCACATGGCAGTGAGGTCTGTATAATTAAACATGGATTCGTAATGTTTTCCGATTGGCAGGTGGCCAATCACCCATCAGGGTTTGCTCCATAAT<br>ACAAGGGTATACGACAATTGGAAGGGGGAGTTAAGCAACAACACAATTGTCATCGATTTTAATCCTGTATGAGGAAAAGTGGGAGAACAGGATACCATAAAACCTACAAAGAGAG<br>GAAGAATTGCGCTACAAAGAACCAGGTAAGTATTCGAAAATACATACTCTATCTGTCATGGTCAAAGCTATTGAATAGTACTTACTGAAATAAATGCCACCTCCTGTACCACCTGAG<br>GAGTGGTTAAGTGTTAACAAAGAGGTTTATTTACAATCAGTTTGATCCAGTATAAACCAGTTGCATACAAGGGTAAAAATCCAAGACTGCTAGGCCGGGATAAGGAAATAGCTGTG<br>AACCAGTATGAGACGAGGGAGCATTCAGGAAACGCGTCGAAAACTAGGGAATTAGTGTTACCATGCAAACCAATACTGCGATAGACAATCTCCCAATGATGGGAACGAGGATGG<br>AATGTCTAGTCCCTTAGTCCCAAACACCCGATGAGGTGTTACATGAGCTAAGACAGTTTAGGCAGCCGCAGGAGCAATGACTACTGCTGGTCCAACCAAGGCAATTGAGGAGTTT<br>ACCAACTGCTGCAAGGCCCTAGTCAGAGTTATGTTCCTTTGATGCACTGTTCTCGTAGGCAAAATTCAAGCTTAAGAAGGAAATTCTTGCAAAAGACACAGTAACGGAACGAGTTT<br>GCGGCCTGGCTAGATAGTTCTGTTTAGTGAGACACAAAAACATTTAGACTGGCACCAACGATTAAAGATTGGCGGGTGGGTCGCATGTCCGCTCTCTGCGGGTACAACTGAGCT<br>ACTTCATCAAATTCTGAGACAGTAGAAATCCGGGATCCATGTGACGCATCCCAACCGAGCCACTTTTTATCCAGGCTCTACTCGTGTACTCACGTTGCAAGTGACTCAAGTTCAGT<br>TGCCACTGCATAGACTCAGGTGCCCTGCCGTAAATCCCAAGGATGTTTTGTCCTTCTCCCTCAAACTAGAGGAGGGACATGGGCTACGGTCAAGAGCTCGAACCCTAAGAGATC<br>AGAGGGCCCCATGAGACTGAAAACTATGGTCCTCGGCCCGGGCAAACCTGAGCACAATGTCCCTGTCTGGATCTAACCACCGACTGAGGGGGCTTGTATAAACTGTTTGTCACA<br>AAGTAATGTATGTTGGGGGAAATAGTAGGCTTTAGCAGCAGTAGAATGTACTTTCATTAATGCCATGAAGTCGTGCCCAAAAGCAGACGATATTGGCAGAGTTCGACATCTGCAC<br>CTCTGAAGTTTAGCGAATCATACATGGTTAAGCAACCTCGCGGAAAGGGGTATAAGCAAATCCAATATAGACTTGAGTGGCGGCGCCAGTAGTCGGGCGTGTGTGTTAAAGTGC<br>GACGCAGAGATTCCCACTGGATATGGGCGCCGGTTCGCCATGGTACAAGGCAATCATGCGTACATCGCGTTTTGCTTGAAGCGTCAGAGCACACTCAAATGTGTACATTTATTCG<br>TTTCATGCATCCTCCTATGTTCCTGTTGCAGCTTAGCTATGCAGTGTTGTGACTGCAAAGCTTGCAAAGATCATGGAGGTACACTCTACACGGTTTTCATAAAGATGACAAGCAAT<br>CGACCCCACCTACGTCACGCTCTCGCATGGGAAGTGATGAAATCGGTATTCAAGCAGCAACAAGAAAACTCCGTCTTACCATGGTCTTATATTAGGAACCATATTGTAATAAACTA<br>AATCAAGTACTCGGAATTATGGCATCCATAAAACCAGACACGACCAGTCATCAACCCCTTGACCGTTGTCCAGAATCTGCACCCGTAGATGGTTAAGTTCTACCCAGCTAGATTTC<br>TACGTGGTGGAATCAGGCCCTTCAAGGTATAGTCGCCTCAATGTCTAACAGGAAAAGGGATTGGTTTCCTCTGGTCAAAGTAGACATGGATACCATCAAACCAAATCTGTTATCCA<br>AACAGAACACGAAAATATTGAGGTCTAAGACCTTGCAGACTATGCCAGCAATTAATCCAAAACTGATGAACTTCAAGGAGAACTGGCCAGCAAGATGCTCGAGCCCTCCAGCCGA<br>GCATTGAATTGTGGAGTAGATCGTGTAGGGTTCAGAGACCTATTACACTAAAAAGTCGCAAACGAGAGGGGTCTGAGCCGAAGGACTTGGAAATACTTGTGTTGTGTAGATGAGC<br>CCTAATGTGCAACAGTTTGGACTCCACAGGTATAGCGCGCAGACCAGACCGCATCAATAACTTCGTGAACGAGAAACGTGTGAGGTGTGTATCCGAGACTATCCCCTATGGAAT<br>GTGCGACGCCTTTCACAATCTGTGATAAAGAACATTGAACCCTTGCGTCCTTATGCGGTGGTAGGGGAGTGCCAGAAAACCCATGTGGTTGTTACTAGGACACAGAGTTTCCGC<br>GAAGGGCACTGGCTCACTGAATTACCACACCAGACATGTGGAACAGAAGCAATGAGGACGCGAGGTTGCCCGCTAAAAATCCAGTGAACGCAGTTCTGGTTCTCATGTGCGAAT<br>CGGTCATAGTAGTGAGGCTTATTATGCAATTTGGCATTGTTGTAGGGGGGATCTGGAATTAACTTAGAAGTAATTAAGATTCTGTGGCCGTCTTGTTTACTGAGCCCTAGGTTAGT<br>TAACAAACACCTGCAGTAGTTGAGAAAAATGCCCCTTAATACAACTTGCAAAATCTCATATGAAATCACCGGCCCGACACCAAATGATGAATTACTGATATATTGGAGTGTCTAATC<br>TTACAAACTAGGCCTGCCAGACATGGGGGCATGTTCTCTGCTGTTGAAAAAATGAATCGAAGTCCAGCGCTGCGACTTCCACACAATACAGCATCCAGTCAGTGGAACGGGCAT<br>AGCCATGTAAACGGTTGCGTGCTTGGTTCTACACCCCGGTAGCGGATGCGTCCATGTCGTCCGGAAAATAATTGGGTGTGGCCAAACCCTCTACCACCAATTAGACGGGTTCCA<br>AAATCCTACATTGATGTGCAGGGGTCATCACTGCCTTACGAGGTCTGAAGAGGTGTCTTAATCCACTGGGGACACATGAGGAATCAGTACAGGGCCGCAATCGCAAAATTCTGCA<br>AATACAAAGAAGGACGCACAATAACTGATCTCGAACCAGCTTGAGAGCAGCCATTATAGTTGGGAAGCAGCTGAACGACACCCAACATACAACTGTTTGTACGTCCGCGGTTCCC<br>ATTGGC |
| LMLv1-T21 | TAATACGACTCACTATAGTTGCAATGGCTGGCGGTAATATTGTTCTGGATATTACCAGCAAGGCCGATAGTTTGAGTTCTTCTACTCAGGCAAGTGATGTTATTACTAATCAAAGAA<br>GTATTGCTACAACGGTTAATTTGCGTGATGGACAGACTCTTTTACTCGGTGGCCTCACTGATTATAAAAACACTTCTCAGGATTCTGGCGTACCGTTCCTGTCTAAAATCCCTTTAA<br>TCGGCCTCCTGTTTAGCTCCCGCTCTGATTCTAACGAGGAAAGCACGTTATACGTGCTCGTCAAAGCAACCATAGAATGTGAATGGAAGATCTTTGTTCTTAAAGAGTGAGTTAGC<br>GGTTCCATATTGAGTAGTAAACATAGGCCGCTTTCTTATATTGCTCAAGCTCACCACAATTGAACATTGGCATCAAGTTTGCGGAGTTCGGAGCCCATGGCCCAACGTGCAGTTG<br>ACAGTGTATCTAGAGTAGCCTCCACATGGCGGTGAGAAAGGTATAATTATACATGGATTTGTAATGATTTCCGAGTGGCCGGTGGCCAATCACTCATCAGGGCTTGCTCCACCAT<br>ACGTGTAGATACGACAAATGGAAGGGGGATTTTAGCAATGCCACAAGTGTCAAGTTCTGTGACCATGTATTAGGAGAAGTGGGACAAGAAGATACCAAAAAACCAGCAGAGACA<br>GGAAAAACTGCAGTACAGACTACCGGATAAGTAGTCTAAAATACATCCTCGATCTTTCATGGTCAAACTTATTGAATAGTGCTCAATGAAATAAATGCTACCTGATGTACTACCTCA<br>TGGGCGGTTAAGTGTAATCAAACAAGTTTCTTTACAATGAGTTTGATCCAGTATAGACCAGCTGAGTACAAGGATAAAAATCCAAGCCTGCTACGGCTGGAAAAGGAAATGGTTGT<br>AAACCAGTATGAATCGAAGCAGCATTAAGGAAGCGCGTCCAAACCTAGGGAATTAGCGTTATCATACAAAGCAATACTGCGATTCCCATTAGCCCAATGATGGGAACTCGGATGG<br>AATCGCAAGTCACATAGTCCCAAACAGCCCATGCGGTGTTACCTTAGTTAAGACAGCTACGGACGCTGCAGAAGCATTGAATACTGCTGGTCCAACCAGCGCAATTGAGGTCTTT<br>GACAAGTGCTGCAAGGCCCTTGGCAGAGTTATGTCATTTTAATACAGTGTGCTCGCAGGCAAAATTCAAGTTTAATATGTATATTCTTGCAAAAGACAAAGTAACGGAACGAGTTT<br>GCGGCCTGGCTAAATCATTCTGTCCAGTGCGACACAAGAACATATAGACTGTCCCCAACTCTTTCAGATTAGCGGGTGGGTCGCACATGCGCCGCATGTGAGTACGACTGCGCT<br>ACTTCATCAAATCCTGAGACAGTAGAAATCCGGGATCCATGTAACGCTTCCGTACCGAGCCCCCTTTTATCCGGGCTCCGCATGTATACGCACGTTGCAAGTGATTCAAGTTCAG<br>TTGACACTGCATAGGCTCCGGTGCCTAGGGGTAAGTCCCGTGGATGTTTTGTCCCTCCCCCACAAAATAGAAGAGTGACATGGGCTACGGTCAAGAGCTCGTACCCTAATAGGT<br>AACAGGGCCCCATGAGAGTGAAAAGTGTGCTTCGTTGCACGGGCAAAGATGAGGACAAATGCCTTGTTTGGGTGTAACCACCGACTGAGGGTGCTTGTATAAACTGTTTGTCAAT<br>AAGGAATGATTGTCGGGGGGAAAAGTAGGCTTTGGCAGCAGTAGAATGTACCTTCATAAATGCCATCCAGCCCTGCCCAACAGCACACGAGATTGGAAGAGTTCACCATCTGCA<br>CATCTGAAGTTTAGGGAGTCTTACATGGTTAAGCGACCTCGCGGAATGGGGTATAAGCCAACCCAAGATATACTCGCGTGGCCCCGCCATTAGTAGGCCGTGAGAGTTTAACTG<br>TGACGAAGTGATTCCTACTGGATATGGGCCCCGGTTCTCAATAGTGCCAGGCAATCATGGGTACCTCGCGTTTTGCTTGAAGCATCACATCACCGTCAAATGAGAACATTTTTTTG<br>TCTTATGCATGCTTCTATTTACCTCTTGGGACTAAGCCATGCATTGTGGTGACTGCAAACCTTGAAAACATCATGGAGGAGCTCCCTACACGGTTTGCATAAAGATGACTAGCGAA<br>CGACCTCACCTAGGTTGCGCTCCCGCATGGGAAGTAATGAAAGCGGTATTTAATCGCCCCCGAGATCACTCCGTCTTCCCAAGCACTTATATTAGGAAACATATTGCAATAAAGT<br>AAATTAAGGACTCGGAATTATGGCAGTCAGAAATACTGACACGGCCAGCCTTCAGCCCATTCACCGTTGTCCAGAATCTGCACCCGTAGATCGTTTAGTTCAACAGAGGTAGATT<br>TCTACGTTGTGGAAACAGACCCTTCAAGGGAAACTCGCCTCAATGTCTAAAAGGAAAAGGGATCGGTGTCCTCTGGTGCCAGTAGATGTGTGTAGCATACAACCAAAACTGGAAA<br>CATAACGGAACACCAAAACATGGAGGTCTGAGACCTTGCAGACTGTGCCACCAATTTGTCAATATCTGATTAACTTCAAGGAGAACTGTCCAGCAAGACGGTTGATCCCTCAAGC<br>CGAGGATTGAATTGTAGAATAGATATTGTAGGGTTCACAGACATAGTACACTAAAAAGTCGCTCACGATCGGGCTCTCAGCCGAATAACTTGTACATACTTGTGTTGTGTTGATGA<br>TTCGCAACGCCTCCCGGTTTGGACTCCACAGGTAAAGTGCGCAGACACGACCGCATCAAGAACTTCTGGAATGAGACACGTGTGAGGTGTACATCCTAGACTATAATCTATGGAA<br>ATTGCGATGCTGGGCACAATCTGGGACAATGAACATTGAACGCTCGCGTCGTTCTGCGTTGTGAGCGGAGTGCCAGAAAACGCACGTGGATGATACCAGGACACAGAGTTTCG<br>GCAAAGGCCACTGGCTCACCGATTTACCACACCGTACAGGTGGAACTGCAGCAATGAGGACGCTACGTTGCACGCTAAAAATCAAGTGAACCGAGTTCTGGTTCTCATGTGCAA<br>CTAGAGCATTGTAGTGAGCCGTAATATGCAAAATGGCATTGTTGTTTGGGGGATCTGGAATTAGTTTAGAAGTAATTAAGACTCTGTGTGTGTCTTGTTTACTGATCCCTAGGTTAG<br>TTAACCGACTGCTCCAGAAATTAAGAAAAATGCCCCAAAATACAACTTGTAAAATGTCATATGTAATCACCGGACCGAGACCAAATGATGAATTAAAGATATATTGGAATGTCTCAT<br>CTTACTACCAAGGACTGCCAGAAGTTTGGGCATATTTTTTTTTGTTGAAAAAATGAAACGAAGTACAGAGGATAGACGTACATACAATACAGCATCAAGTCAGTGGAACAAACAAAT<br>CGATGTTAGCGGTTGGATGTTTGGTTCTACACACGGGTAGGGGATCCATCCATGACGTGCGGAACATAATTGGGAGTGCCCAATGCCTCTACCAGCGATTAGACGGGTTCCAAC<br>ACCCCAGATTAATGTGCCGGGGTCATCACAGGCCTACAGGGTCTGAACAGGTGTCATTATCCACTGGGGATACATGAGCAATCAGTACGGAGCCGCATTCGCATAGTTCTGGAA<br>ATACAACCAGGGGCGGACGTTGACTGATCTAGAATCAGCCTGAGCGCGGCGATTATAGTTGGGAACCAGCGGAACGACACCCATCATTCAAATGTTTGTACGTCCACGGTTCCC<br>GTAGGG |
| LMLv2-T00 | CAATCCGCCCTCACTACAACCGTAATACGACTCACTATAGTTGCAATGGCTGGCGGTAATATTGTTCTGGATATTACCAGCAAGGCCGATAGTTTGAGTTCTTCTACTCAGGCAAG<br>TGATGTTATTACTAATCAAAGAAGTATTGCTACAACGGTTAATTTGCGTGATGGACAGACTCTTTTACTCGGTGGCCTCACTGATTATAAAAACACTTCTCAGGATTCTGGCGTACC<br>GTTCCTGTCTAAAATCCCTTTAATCGGCCTCCTGTTTAGCTCCCGCTCTGATTCTAACGAGGAAAGCACGTTATACGTGCTCGTCAAAGCAACCATAGCCTACAACCAAGATGGTG<br>TTCCGAAGACATTGCCTCTTGGCAAGAAACATTGAATCCACCAGACGTGGGCACCTCAACAAACCAGACCCCAGACAAACAGGTGTGGCAAAAGACTCATGAGCATGCAAGGAT<br>TCAGAGGGGCCCCATTGACTGCTGCATCAGAAGCCCAAGCTTACTTCTTGCTGGTGGGCAACTGACAACGTCAAGGCCACGAACCCCCGCCTGCGCCCGTATCATTATCTGTCC<br>CCCTTTGAAGATAGAATAAACTTTTTCGCCGTTAATGGCTCATGGGCCAAGGAAAACTGAGCAGCTAAGTGACCTGCCACCTGTCGGCCGTTAGGTAGCTTCCATCTCCCTCTCC<br>ATTTGAAAATATAGAGGCAGTAAAGAAATCGTTCTGTGTTCAGCTGTTCATCGGCTGGGACATAGTTCATAATTTGCGCTGATTCCCTAACTCTTGCTGGCCTGATAGCCAACAGT<br>CATGCTACCCGAAGTCTTTAATTAGTTTCGCCAATTCAACAAGAGGGTTGGCCCGTAAGAATGGAAGCGGAGCCGATGGCTCAATGTGGATCCCCTCAAATATCAAACCCAACAC<br>CCGATGGTACTAATCCTTTAGGAGCCTATCTCTACCGTATGAATAGATCGTTCCATAGGGCATGCATGATGCCCATTTCGTGGAAGGAGCAAGTCGACTCTTCAGGGCGGGGAG<br>ACAAACAGCCACCGATTTGGTCAACTTTAAATGACAATGCGGAAACTATAATAAGTATAGCGGTTATTCTGCTTCACCCAAGAAGTCGGTTCCACGGGACGTTCAAGGAAAGTAGT<br>TTCAAGAACGTTCACACTCATGAACGTACCAACAACGCAAGTTCTAAGACCCAGACCCACGTGCCCTGGAGACGCGTGCTGCGGCAAATCGATTATTGTATCCCAACCAGAGATC<br>GTCTCGTTCACTCTCATCCCAGCCGATACTGCGGCCTATTAGGGACAGAGCAGTGCCACAGACCGCAGTTGATCATGCCAGAGTAGAGACAGAAATGACGCCAAGAGGCTCTGA<br>TACAATCTCCTCATTGAGACCGTTTACCCTCTGCTTTCGAACCAATAATGGGCAATTACCAGACTACTGACTATCTTATCAGCTCTTTCCCTCAATTGAGAGCGCAAAGTCTGTCTC<br>CAGCTACAAATGGTAAACTTCCCTCTTGTCACTTGAAGGGATACAAGTTGATTTTTCACAATTGAAGGGGTGAGAGTAGTACAATGGTAAAAAGGTTTTAAGGGATTTAACAATCGT<br>GATAGAGGAACTGAACACTCCTGAGAATAGCACTACATCTGTTTGCAGACGTGATGTCCAGCACATAGAGTTCACTAACCACGCTGCAAAAACTCATGTAGCTTTAATACTTCCAA<br>CTATACTTACATACAGTACTGCCATCACTCCGGTAATCCAGACGAATCTGGTAAGAAGTGCAGGATAGCAGACCCAAGTGGAGCCAGGCATTTTGTTCTACAACCCTTGGAATAT<br>CCGCTACTCATCCGGCACTCGTAAGGGCCATCATGCCATCGGCCACAGCAAGAGGTGAATTGCATTGGGCAACTCGGGGTAGCATGCTGCCGGGGGCGACCTTCTGCAAAGTG<br>ACTACACGGTGAGGTCTCCAATACAGTTTTTTGGCATTTAGCATGATTGCTCCTAGGCAATCTACAAGAGCGACAACTCCTTTCTGAGATGGGAAGGGAGTGTACCCTTGGTTTG<br>CCCCTGAATCTATACCTGACTGAGGGTAGGTGGGAGGTTCTTCCCGCAAGAATCATATTGCCTTTCAGAACAATACTTGTCTCCTACATCCCTTGGTTAAAAAGATACGGACCAGT<br>TTAAAAACATCCAGAATCACTAATGCCATAAGTGCGCAAGTGAGCACTGGGTGATGCATGGGGTCGATTAATTGCGAGAAAGCAGATTCCCTGGAATTGACCCTGTAATGCGGCC<br>GAGTCTCTTCACAGCCCAATATGCAAAACCTATGGCCATCATTGAAAGCGAAAAATCGGAAACAGTGTTTTAGAACCCAGAGATCCCAAGGGGAAGTTTCATTCTTTCCCACTCAA<br>AGGGTGGCTGTATCAAGGTATGGGCCTAGCGCCCAAATCATGGTAGGGTGCCATAGCATATGACACAGGTTACTCAGGAGATGTGATAACCTGTCATGACTGAAGTAAAATTTTT<br>GAACACACCAAACATGGCATCAGTCCTAAGTAGCCGCATGAGCAAATGGGAAATTTTTACGCCTGTACTAGCTTTCAAAATGAGCCTTGATAAGCATAATAAAAAAAAACAAGGGA<br>ATATACAGGAGGGAAATACCAGTAGAGAACCACCCAGCATGGGTAGACTCTATGAAATAACCTTTGCATGGCAGGCCTGAGAAATCATGAGCACAAACCGGAAACAGAAAAAGA<br>GGGCTACACAACCTGAACCCTCTGAAACTCATTCATGAGCAATAGAAGTACACTTAGTTTAACGCCTATTAAGGCATTGATGATGCGCTGTCATCGTTTCACAGCATGTCATCATC<br>TGAATTGTTTGCACTGGGATAAGGCTGTGGGGCTGGTATCCAAAGACAACGCATTTTCATCTTGCATAGACCTGGTTCATGAAAAGACAGTTCCAATCATTCTGAGGCATCGTAAG<br>GAAAAGCATCATCCAGATTATGTCAATGTAGCAACCCACAGAGACTTGGTTTCGTTGCCTCAAAGAGATCCGTCGCTACTACTGTTCAAGGGGAGCGATCAGCATAGGATCAGCA<br>ATGATTACATTCCGCTTTGCCGATCCCTTAAGCCAGTGGGAGGGAATAAATCTTAATATGCGATGGAAGATGTGGCTTTGCGTTCCCTTTCACAAAGCAATATCAGAAAATCACTC<br>CCACACTTACTTAGTATCAAATGTTGAGGCGCACCGATTGCCAAGACTCGGAAAGTGGTTGGGCAGCAGAGTTACTGAGCCATGAAAATTCAGCTGTATGATTAGACCTAAGTTA<br>AAAAAATGGTCAGAGGTTTAGGGAAACTTTTGTGGAAGGCTACAGGAGTGTGACTTCACCTATCAGGTCGGCCCACCTGTTTCCACCGCCTCATGACCAACACAGGGGTGGTTG<br>AAAGTCCAAGATCCTTCAAACTGTGCGACCTAGTAAAAATGATCCGGCCAGTTAGTTCTCGTCATCGCAGAGAATCAACTGTCGGCCCCATTTTGATCGTAACAGTGCATTGATTA<br>TCACTTCATCACTTGGGCCATGTCAATTCAGAGCTAGAATATTTGAAGTAGAGTAACTCGCTCTTTCTTGGAAGGGGGGAGAGAGGGAAGTGTAGCTTAAAGCTAAATTAATGGAT<br>TCAAACACCCTCTTGGACTTCCCGTTGCTGATTATAGAGGTCGTGCATTTCCGGCCTTTATGCCACATTTGAAGGAACTTATCAGGAAAATGGCAAGAGTGCAGGGAAGACAACT<br>TTCGTCACGAGAGTGAATAACGTCCTACTCTGGCGTCGATGAGGGA |

| | |
|---|---|
| LMLv2-T01 | CAATCCGCCCTCACTACAACCGTAATACGACTCACTATAGTTGCAATGGCTGGCGGTAATATTGTTCTGGATATTACCAGCAAGGCCGATAGTTTGAGTTCTTCTACTCAGGCAAG<br>TGATGTTATTACTAATCAAAGAAGTATTGCTACAACGGTTAATTTGCGTGATGGACAGACTCTTTTACTCGGTGGCCTCACTGATTATAAAAACACTTCTCAGGATTCTGGCGTACC<br>GTTCCTGTCTAAAATCCCTTTAATCGGCCTCCTGTTTAGCTCCCGCTCTGATTCTAACGAGGAAAGCACGTTATACGTGCTCGTCAAAGCAACCATAGCCTACAACCAAGATGGTG<br>TTCCGAAGACATTGCCTCTTGGCAAGAAACATTGAATCCACCAGACGTGGGCACCTCAACAAACCAGACCCCAGACAAACAGGTGTGGCAAAAGACTCATGAGCATGCAAGGAT<br>TCAGAGGGGCCCCATTGACTGCTGCATCAGAAGCCCAAGCTTACTTCTTGCTGGTGGGCAACTGACAACGTCAAGGCCACGAACCCCCGCCTGCGCCCGTATCATTATCTGCCC<br>CCCTTTGAAGATAGAATGAACTTTTTCGCCATTAATGGCTCATGGGCCAAGGAAAACTGAGCAGCTAAGTGACCTGCCACCTGTCGGCCGTTAGGTAGCTTCCATCTCCCTCTCC<br>ATTTGAAAATATAGAGGCAGTAAAGAAATCGTTCTGTGTTCAGCTGTTCATCGGCTGGGACATAGTTCATAATTTGCGCTGATTCCCTAACTCTTGCTGGCCTGATAGCCAACAGT<br>CATGCTACCCGAAGTCTTTAATTAGTTTTGCCAATTCAACAAGAGGGTTGGCCCGTAAGAGTGGAAGCGGAGCCGATGGCTCAATGTGGATCCCCTCAAATATCAAACCCAACAC<br>CCGATGGCACTAATCCTTTAGGAGCCTATCTCTACCGTATGAATAGATCGTTCCATAGGGCATGCATGATGCCCATTTCGTGGAAGGAGCAAGTCGACTCTTCAGGGAGGGGAG<br>ACAAACAGCCACCGATTTGGTCAACTTTAAATGACAATGCGGAAACTATAATAAGTATAGCGGTTATTCTGCTTCACCCAAGAAGTCGGTTCCACGGGACGTTCAAGGAAAGTAGT<br>TTCAAGAACGTTCACACTCATGAACGTACCAACAACGCAAGTTCTAAGACCCAGACCCACGTGCCCTGGAGACGCGTGCTGCGGCAAATCGATTATTGTATCCCAACCAGAGATC<br>GTCTCGTTCACTCTCATCCCAGCAGATACTGCGGCCTATTAGGGACAGAGCAGTGCCACAGACCGCAGTTGATCATGCCAGAGTAGAGACGGAAATGACGCCAAGAGGCTCTGA<br>TACAATCTCCTCGTTGAGACCGTTTACCCTCTGCTTTCGAACCAATAATGGGCAATTACCAGACTACTGACTATCTTATCAGCTCTTTCCCTCAATTGAGAGCGCAAAGTCTGTCTC<br>CAGCTACAAATGGTGAACTTCCCTCTTGTCACTTGAAGGGATACAAGTTGATTTTTCACAATTGAAGGGGTGAGAGTAGTACAATGGTAAAAAGGTTTTAAGGGATTTAACAATCG<br>TGATAGAGGAACTGAACACTCCTGAGAATAGCACTACATCTGTTTGCAGACGTGATGTCCAGCACATAGAGTTCACTAACCACGCTGCAAAAACTCATGCAGCTTTAATACTTCCA<br>ACTATACTTACATACAGTACTGCCATCACTCCGGTAATCCAGACGAATCTGGTAAGAAGTGCAGGATAGCAGACCCAAGTGGAGCCAGGCATTTTGTTCTACAACCCTTGGAATAT<br>CCGCTACTCATCCGGCACTCGTAAGGGCCATCATGCCATCGGCCACAGCAAGAGGTGAATTGCATTGGGCAACTCGAGGTAGCATGCTGCCGGGGGCGACCTTCTGCAAAGTG<br>ACTACACGGTGAGGTCTCCAATACAGTTTTTTGGCATTTAGCTTGATTGCTCCTAGGCAATCTACAAGAGCGACAACTCCTTTCTGAGATGGGAAGGGAGTGTACCCTTGGTTTGC<br>CCCCGAATCTATACCTGACTGAGGGTAGGTGGGAGGTTCTTCCCGCAAGAATCATATTGCCTTTCAGAACAATACTTGTCTCCCACATCCCTTGGTTAAAAAGATACGGACCAGTT<br>TAAAAACATCCAGAATCACTAATGCCATAAGTGCGCAAGTGAGCACTGGGTGATGCATGGGGTCGATTAATTGCGAGAAAGCAGATTCCCTGGAATTGACCCTGTAATGCGGCCA<br>AGTCTCTTCACAGCCCAATATGCAAAACCTACGGCCATCATTGAAAGCGAAAAATCGGAAACAGTGTTTTAGAACCCAGAGATCCCAAGGGGAAGTTTCATTCTTTCCCACTCAAA<br>GGGTGGCTGTATCAAGGTATGGGCCTTGCGCCCAAATCATGGTAGGGTGCCATAGCATATGACACAGGTTACTCAGGAGATGTGATAACCTGTCATGAATGAAGTAAAATTTTTG<br>AACACACCAAACATGGCATCAGTCCTAAGTAGCCGCATGAGCAAATGGGAAATTTTTACGCCTGTACTAGCTTTCAAAATGAGCCTTGATAAGCATAATAAAAAAAAACAAGGGAA<br>TATACAGGAGGGAAATACCAGTAGAGAACCACCCAGCATGGGTAGACTCTATGAAATAACCTTTGCATGGCAGGCCTGAGAAATTATGAGCACAAACCGGAAACAGAAAAAGAG<br>GGCTACACAACCTGAACCCTCCGAAACTCATTCATGAGCAATAGAAGTACACTTAGTTTAACGCCTATTAAGGCATTGATGATGCGCTGTCATCGTTTCACAGCATGTCATCATCT<br>GAATTGTTTGCACTGGGATAAGGCTGTGGGGCTGGTATCCAAAGACAACGCATTTTCATCTTGCATAGACCTGGTTCATGAAAAGACAGTTCCAATCATTCTGAGGCATCGTAAG<br>GAAAAGCATCATCCAGATTATGTCAATATAGCAACCCACAGAGACTTGGTTTCGTTGCCTCAAAGAGATCCGTCGCTACTACTGTTCAAGGGGAGCGGTCAGCATAGGATCAGCA<br>ATGATTACATTCCGCTTTGCCGATCCCTTAAGCCAGTAGGAGGGAATAAATCTTAATATGCGATGGAAGATGTGGCTTTGCGTTCCCTTTCACAAAGCAATATCAGAAAATCACTA<br>CCACACTTACTTAGTATCAAATGTTGAGGCGCACCGATTGCCAAGACTCGGAAAGTGGTTGGGCAGCAGAGTTACTGAGCCATGAAAATTCAGCTGTATGATTAGACCTAAGTTA<br>AAAAAATGGTCAGAGGTTTAGGGAAACTTTTGTGGAAAGCTACAGGAGTGTGACTTCACCTATCAGGTCGGCCCACCTGTTTCCACCGCCTCATGACCAACACAGGGGTGGTTG<br>AAAGTCCAAGATCCTTCAAACTGTGCGACCTAGTAAAAATGATCCGGCCAGTTAGTTCTCGTCATCGCAGAGAATCAACTGTCGGCCCCATTTTGATCGTAACAGTGCATTGATTA<br>TCACTTCATCACTTGGGCCATGTCAATTCAGAGCTAGAATATTTGAAGTAGAGTAACTCGCTCTTTCTTGGAAGGGGGTAGAGAGGGAAGTGTAGCTTAAACCTAAATTAATGGAT<br>TCAAACACCCTCTTGGACTTCCCGTTGCTGATTATAGAGGTTGTGCATTTCCGGCCTTTATGCCACATTTGAAGGAACTTATCAGGAAAATGGCAAGAGTGCAGGGAAGACAACTT<br>TCGTCACGAGAGTGAATAACGTCCTACTCTGGCGTCGATGAGGGA |
| LMLv2-T02 | CAATCCGCCCTCACTACAACCGTAATACGACTCACTATAGTTGCAATGGCTGGCGGTAATATTGTTCTGGATATTACCAGCAAGGCCGATAGTTTGAGTTCTTCTACTCAGGCAAG<br>TGATGTTATTACTAATCAAAGAAGTATTGCTACAACGGTTAATTTGCGTGATGGACAGACTCTTTTACTCGGTGGCCTCACTGATTATAAAAACACTTCTCAGGATTCTGGCGTACC<br>GTTCCTGTCTAAAATCCCTTTAATCGGCCTCCTGTTTAGCTCCCGCTCTGATTCTAACGAGGAAAGCACGTTATACGTGCTCGTCAAAGCAACCATAGCCTACAACCAAGATGGTG<br>TTCCGAAGACATTGCCTCTTGGCAAGAAACATTGAATCCACCAGACGTGGGCACCTCAACAAACCAGACCCCAGACAAACAGGTGTGGCAAAAGACTCATGAGCATGCAAGGAT<br>TCAGAGGGGCCCCATTGACTGCCGCATCAGAAGCCCAAGCTTACTTCTTGCTGGTGGACAACTGACAACGTCAAGGCCACGAACCCCCGCCTGCGCCCGTATCATTATCTGTCC<br>CCCTTTGAAGATAGAATAAACTTTTTCGCCGTTAATGGCTCATGGGCCAAGGAAAACTGAGCAGCTAAGTGACCTGCCACCTGTCGGCCGTTAGGCAGCTTCCATCTCCCTCTCC<br>ATTTGAAAATATAGAGGCAGTAAAGAAATCGTTCTGTGTTCAGCTGTTCATCGGCTGGGACATAGTTCATAATTTGCGCTGATTCCCTAACTCTTGTTGGCCTGATAGCCAACAGT<br>CATGCTACCCGAAGTCTTTAATTAGTTTCGCCAATTCAACAAGAGGGTTGGCCCGTAAGAATGGAAGCGAAGCCGATGGCTCAATGTGGATCCCCTCAAATATCAAACCCAACAC<br>CCGATGGTACTAATCCTTTAGGAGCCTATCTCTACCGTATGAATAGATCGTTCCATAGGGCATGCATGATGCCCATTCCGTGGAAGGAGCAAGTCGACTCTTCAGGGCGGGGAG<br>ACAAACAGCCACCGATTTGGTCAACTTTAAATGACAATGCGGAAACTATAATAAGTATAGCGGTTATTCTGCTTCACCCAAAAAGTCGGTTCCACGGGACGTTCAAGGAAAGTAGT<br>TTCAAGAACGTTCACACTCATGAACGTACCAACAACGCAAGTTCTAAGACCCAGACCCACGTGCCCTGGAGACGCGTGCTGCGGCAAATCGATTATTGTATCCCAGCCAGAGAT<br>CGTCTCGTTCACTCTCATCCCAGCCGATACTGCGGCCTATTAGGGACAGAGCAGTGCCACAGACCGCAGTTGATCATGCCAGAGTAGAGACAGAGATGACGCCAAGAGGCTCT<br>GATACAATCTCCTTATTGAGACCGTTTACCCTCTGCTTTCGAACCAATAATGGGCAATTACCAGACTACTGACTATCTTATCAGCTCTTTCCCTCAATTGAGAGCGCAAAGTCTGTC<br>TCCAGCTACAAATGGTAAACTTCCCTCTTATCACTTGAAGGGATACAAGTTGATTTTTCACAATTGAAGGGGTGAGAGTAGTACAATGGTAAAAAGGTTTTAAGGGATTTAACAATC<br>GTGATAGAGGAACTGAACACTCCTGAGAATAGCACTACATCTGTTTGCAGACGTGATGTCCAGCACATAGAGTTCACTAACCACGCTGCAAAAACTCATGTAGCTTTTATACTTCC<br>AACTATACTTACATACAGTACTGCCATCACTCCGGTAATCCAGACGAATCTGGTAAGAAGTGCAGGATAGCAGACCCAAGTGGAGCCAGGCATTTTGTTCTACAACCCTTGGAAT<br>ATCCGCTACTCAGCCGGCACTCGTAAGGGCCATCATGCCATCGGCCACAGCAAGAGGTGAATTGCATTGGGCAACTTGGGGTAGCATGCTGCCGGGGGCGACCTTCTGCAAAG<br>TGACTACACGGTGAGGTCTCTAATACAGTTTTTTGGCATTTAGCATGATTGCTCCTAGGCAATCTACAAGAGCGACAACTCCTTTCTGAGATGGGAAGGGAGTGTACCCTTGGTTT<br>GCCCCTGAATCTATACCTGACTGAGGTTAGGTGGGAGGTTCTTCCCGCAAGAATCATATTGCCTTTCAGAACAATACTTGTTTCCTACATCCCTTGGTTAAAAAGATACGGACCAG<br>TTTAAAAACATCCAGAATCACTAATGCCATAAGTGCGCAAGTGAGCACTGGGTGATGCATGGGGTCGATTAATTGCGAGAAAGCAGATTCCCTGGAGTTGACCCTGTAATGCGGC<br>CGAGTCTCTTCACAGCCCAATATGCAAAACCTATGGCCATCATTGAAAGCGAAAAATCGGAAACAGTGTTTTAGAACCCAGAGATCCCAAGGGGAAGTTTCATTCTTTCCCACTCA<br>AAGGGTGGCTGTGTCAAGGTATGGGCCTAGCGCCCAAATCATGGTAGGGTGCCATAGCATATGACACAGGTTACTCAGGAGATGTGATAACCTGTCATGACTGAAGTAAAATTTT<br>TGAACACACCAAACATGGCATCAGTCCTAAGTAGCCGCATGAGCAAATGGGAAATTTTTACGCCTGTACTAGCTTTCAAAATGAGCCTTGATAAGCATAATAAAAAAAAACAAGGG<br>AATATACAGGAGGGAAATACCAGTAGAGAACCACCCAGCATGGGTAGACTCTATGAAATAACCTTTGCATGGCAGGCCTGAGAAATCATGAGCACAAATCGAAAACAGAAAAAGA<br>GGGCTACACAACCTGAACCCTCTGAAACTCATTCATGAGCAATAGAAGTACACTTAGTTTAACGCCTATTAAGGCATTGATGATGCGCTGTCATCGTTTCACAGCATGTCATCATC<br>TGAATTGCTTGCACTGGGATAAGGCTGTGGGGCTGGTATCCAAAGACAACGCATTTTCATCTTGCATAGACCTGGTTCATGAAAAGACAGTTCCAATCATTCTGAGGCATCGTAA<br>GGAAAAGCATCATCCAGATTATGTCAATGTAGCAACCCACAGAGACTTGGTTTCGTTGCCTCGAAGAGATCCGTCGCTACTACTGTTCAAGGGGAGCGATCAGCATAGGATCAGC<br>AATGATTACAGTCCGCTTTGCCGATCCCTTAAGCCAGTGTGAGGGAATAAATCTTAATATGCGATGGAAGATGTGGCTTTGCGTTCCCTTTCACAAAGCAATATCAGAAAATCACT<br>CCCACACTTACTTAGAATGAAATGTTGAGGCGCACCGATTGCCAAGACTCGGAAAGTGGTTGGGCAGCAGAGTTACTGAGCCATGAAAATTCAGCTGTATGATTAGACCTAAGTT<br>AAAAAAATGGTCAGAGGTTTAGGGAAACTTTTGTGGAAGGCTACAGGAGTGTGACTTCACCTATCAGGTCGGCCCACCTGTTTCCACCGCCTCATGACCAACACAGGGGTGGTT<br>GAAAGTCCAAGATCCTTCAAACTGTGCGACCTAGTAAAAATGATCCGGCCAGTTAGTTCTCGTCATGGCAGAGAATCAACTGTCGGCCCCATTTTGATCGTAACAGTGCATTGATT<br>ATCACTTCATCACTTGGGCCATGTCAATTCAGAGCTAGAATATTTGAAGTAGAGTAACTCGCTCTTTCTTGGAATGGGGGAGAGAGGGAAGTGTAGCTTAAAGCTAAATTAATGGA<br>TTCAAACACCCTCTTGGACTTCCCGTTGCTGATTATAGAGGTCGTGCATTTCCGGCCTTTGTGCCACATTTGAAGGAACTTATCAGGAAAATGGCAAGAGTGCAGGGAAGACAAC<br>TTTCGTCACGAGAGTGAATAACGTCCTACTCTGGCGTCGATGAGGGA |
| LMLv2-T03 | CAATCCGCCCTCACTACAACCGTAATACGACTCACTATAGTTGCAATGGCTGGCGGTAATATTGTTCTGGATATTACCAGCAAGGCCGATAGTTTGAGTTCTTCTACTCAGGCAAG<br>TGATGTTATTACTAATCAAAGAAGTATTGCTACAACGGTTAATTTGCGTGATGGACAGACTCTTTTACTCGGTGGCCTCACTGATTATAAAAACACTTCTCAGGATTCTGGCGTACC<br>GTTCCTGTCTAAAATCCCTTTAATCGGCCTCCTGTTTAGCTCCCGCTCTGATTCTAACGAGGAAAGCACGTTATACGTGCTCGTCAAAGCAACCATAGCCTACAACCAAGATGGTG<br>TTCCGAAGACATTGCCTCTTGGCAAGAAACATTGAATCCACCAGACGTGGGCACCTCAACAAACCAGACCCCAGACCAACAGGTGTGGCAAAAGACTCATGAGCATGCAAGGAT<br>TCAGAGGGGCCCCATTGACTGCTGCATCAGAAGCCCAAGCTTACTTCTCGCTGGTGGGCAACTGACAACGTCAAGGCCACGAACCCCCGCCTGCGCCCGTATCATTATCTGTCC<br>CCCTTTGAAGATAGAATAAACTTTTTCGCCGTTAATGGCTCATGGGCCAAGGAAAACTGAGCAGCTAAGTAACCTGCCACCTGTCGGCCGTTAGGTAGCTTCCATCTCCCTCTCC<br>ATTTGAAAATATAGAGGCAGTAAAGAAATCGTTCTGTGTTCAGCTGTTCATCGGCTGGGACATAGTTCATAATTTGCGCTGATTCCCTAACTCTTGCTGGCCTGATAGCCAACAGT<br>CATGCTACCCGAAGTCTTTAATTAGTTTCGCCAATTCAACAAGAGGGTTGACCCGTAAGAGTGGAAGCGGAGCCGATGGCTCAATGTGGATCCCCTCAAATATCAAACCCAACAC<br>CCGATGGTACTAATCCTTTAGGAGCCCATCTCTACCGTATGAATAGATCGTTCCATAGGGCATGCATGATGCCCATTTCGTGGAAGGAGCAAGTCGACTCTTCAGGGCGGGGAG<br>ACAAACAGCCACCGATTTGGTCAACTTTAAATGACAATGCGGAAACTATAATAAGTATAGCGGTTATTCTGCTTCACCCAAAAAGTCGGTTCCACGGGACGTTCAAGGAAAGTAGT<br>TTCAAAAACGTTCACACTCATGAACGTACCAACAACGCAAGTTCTAAGACCCAGACCCACGTGCCCTGGAGACGCGTGCTGCGGCAAATCGATTATTGTATCCCAACCAGAGATC<br>GTCTCGTTCACTCTCATCCCAGCCGATACTGCGGCCTATTAGGGACAGAGCAGTGCCACAGACTGCAGTTGATCATGCCAGAGTAGAGACAGAAATGACGCCAAGAGGCTCTGA<br>TACAATCTCCTCATTGAGACCGTTTACCCTCTGCTTTCGAACCAATAATGGGCAATTACCAGGCTACTGACTATCTTATCAGCTCTTTCCCTCAATTGAGAGCGCAAAGTCTGTCTC<br>CAGCTACAAATGGTAAACTTCCCTCTTGTCACTTGAAGGGATACAAGTTGATTTTTCACAATTGAAGGGGTGAGAGTAGTGCAATGGTAAAAAGGTTTTAAGGGATTTAACAATCG<br>TGATAGAGGAACTGAACACTCCTGAGAACAGCACTACATCTGTTTGCAGACGTGATGTCCAGCACATAGAGTTCACTAACCACGCTGCAAAAACTCATGTAGCTTTAATACTTCCA<br>ACTATACTTACATACAGTACTGCCATCACTCCGGTAATCCAGACGAATCTGGTAAGAAGTGCAGGATAGCAGACTCAAGTGGAGCCAGGCATTTTGTTCTACAACCCTTGGAATAT<br>CCGCTACTCATCCGGCACTCGTAAGGGCCATCATGCCATCGGCCACAGCAAGAGGTGAATTGCATTGGGCAACTCGGGGTAGCATGCTGCCGGGGGCGACCTTCTGCAAAGTG<br>ACTATACGGTGAGGTCTCCAATACAGTTTTTTGGCATTTAGCATGATTGCTCTTAGGCAATCTACAAGAGCGACAACTCCTTTCTGAGATGGGAAGGGAGTGTACCCTTGGTTTGC<br>CCCTGAATCTATACCTCACTGAGGGTAGGTGGGAGGTTCTTCCCGCAAGAATCATATTGCCTTTCAGAACAATACTTGTCTCCTACATCCCTTGGTTAAAAAGATACGGACCAGTT<br>TAAAAACATCCAGAATCACTAATGCCATAAGTGCGCAAGTGAGCACTGGGTGATGCATGGGGTCGATTAATTGCGAGAAAGCAGATTCCCTGGAATAGACCCTGTAATGCGGCC<br>GAGTCTCTTCACAGCCCAATATGCAAAACCTATGGCCATCATTGAAAGCGAAAAATCGGAAACAGTGTTTTAGAACCCAGAGATCCCAAGGGGAAATTTCATTCTTTCCCACTCAA<br>AGGGTGGCTGTATCAAGGTATGGGCCTAGCGCCCAAATCATGGTAGGGTGCCATAGCATATGACACAGGTTACTCAGGAGATGTGATAACCTGTCATGACTGAAGTAAAATTTTT<br>GAACACACCAAACATGGCATCAGTCCTAAGTAGCCGCATGAGCAAATGGGAAATTTTTACGCCTGTACTACCTTTCAAAATGAGCCTTGATAAGCATAATAAAAAAAAACAAGGGA<br>ATATACAGGAGGGAAATACCAGTAGAGAACCACCCAGCATGGGTGGACTCTATGAAATGACCTTTGCATGGCAGGCCTGAGAAATCATGAGCACAAACCGGAAACAGAAAAAGA<br>GGGCTACACAACCTGAACCCTCTGAAACTCATTCATGAGCAATAGAAGTACACTTAGTTTAACGCCTATTAAGGCATTGATGATGCGCTGTCATCGTTTCACAGCATGTCATCATC<br>TGAATTGTTTGCACTGGGATAAGGCTGTGGGGCTGGTATCCAAAGACAACGCATTTTCATCTTGCATAGACCTGGTTCATGAAAAGACAGTTCCAATCATTCTGAGGCATCGTAAG<br>GAAAAGCATCATCCAGATTATGTAAATGTAGCAACCCACAGAGACTTGGTTTCGTTGCCTCAAAGAGATCTGTCGCTACTACTGTTCAAGGGGAGCGATCAGCATAGGATCAGCA<br>ATGATTACATTCCTCTTTGCCGATCCCTTAAGCCAGTGGGAGGGAATAAATCTTAATATGCGATGGAAGATGTGGCTTTGCGTTCCCTTTCACAAAGTAATATCAGAAAATCACTCC<br>CACACTTACTTAGTATCAAATGTTGAGGCGCACCGATTGCCAAGACTCGGAAGGTGGTTGGGCAGCAGAGTTACTGAGCCATGAAAATTCAGCTGTATGATTAGACCTAAGTTAA<br>AAAAATGGTCAGAGATTTAGGGAAACTTTTGTGGAAGGCTACAGGAGTGTGACTTCACCTATCAGGTCGGCCCACCTGTTTCCACCGCCTCATGACCAACACAGGGGTGGTTGA<br>AAGTCCAAGATCCTTCAAACTGTGCGACCTAGTAAAAATGATCCGGCCAGTTAGTTCTCGTCATCGCAGAGAATCAACTGTCGGCCCCATTTTGATCGTAACAGTACATTGATTAT<br>CACTTCATCACTTGGGCCATGTCAATTCAGAGTTAGAATATTTGAAGTAGAGTAACTCGCTCTTTCTTGGAAGGGGGGAGAGAGGGAAGTGTAGCTTAAAGCTAAATTAATGGATT<br>CAAACACCCTCTTGGACTTCCCGTTGCTGATTATAGAGGTCGTGCATTTCCGGCCTTTATGCCACATTTGACGGAACTTATCAGGAAAATGGCAAGAGTGCAGGGAAGACAACTT<br>TCGTCACGAGAGTGAATAACGTCCTACTCTGGCGTCGATGAGGGA |
| LMLv2-T04 | CAATCCGCCCTCACTACAACCGTAATACGACTCACTATAGTTGCAATGGCTGGCGGTAATATTGTTCTGGATATTACCAGCAAGGCCGATAGTTTGAGTTCTTCTACTCAGGCAAG<br>TGATGTTATTACTAATCAAAGAAGTATTGCTACAACGGTTAATTTGCGTGATGGACAGACTCTTTTACTCGGTGGCCTCACTGATTATAAAAACACTTCTCAGGATTCTGGCGTACC<br>GTTCCTGTCTAAAATCCCTTTAATCGGCCTCCTGTTTAGCTCCCGCTCTGATTCTAACGAGGAAAGCACGTTATACGTGCTCGTCAAAGCAACCATAGCCTACAACCAAGATGGTG<br>TTCCGAAGACATTGCCCCTTGGCAAGAAACATTGAATCCACCAGACGTGGGCACCTCAACAAACCAGACCCCAGACAAACAGGTGTGACAAAAGACTCATGAGCATGCAAGGAT<br>TCAGAGGGGCCCCATTGACTGCTGCATCAGAAGCCCAAGCTTACTTCTTGCTCGTAGGCAACTGACAACGTCAAGGCCACGAACCCCCGCCTGCGCCCGTATCATTATCTGTCC<br>CCCTTTGAAGATAGAATAAACTTTTTCGCCGTTAATAGCTCATGGGCCAAGGAAAACTGAGCAGCTAAGTGACCTGCCACCTGTCGGCCGTTAGGTAGCTTCCATCTCCCTCTCC<br>ATTTGAAAATATAGAGGCAGTAAAGAAATCGTTCTGTGTTCAGCTGTTCATCGGCTGGGACATAGTTCATAATTTGCGCCGATTGCCTAACTCTTGCTGGCCTGGTAGCCAACAGT |

| | |
|---|---|
| | CATGCTACCCGAAGTCTTTAATTAGTTTCGCCAATTCAACAAGAGGGTTGGCCCGTAAGAATGGGAGCGGAGCCGATGGCTCAATGTGGATCCCCTCAAATATCAAACCCAACAC<br>CCGATGGTACTAATCCTTTAGGAGCCTATCTCTACCGTATGAATAGATCGTTCCATAGGGCATGCATGATGCCCATTTCGTGGAAGGAGCAAGTCGACGCTTCAGGGCGGGGAG<br>TCAAACGGCCACCGATTTGGGCAACTTTAAATGACAATGCGGAAACTATAATAAGTATAGCGGTTATTCTGCTTCACCCAAGAAGTCGGTTCCACGGGACGTTCAAGGAAAGTAG<br>TTTCAAGAACGTTCACACTCATGAACGTATCAACAACGCAAGTTCTAAGACCCAGACCCACGTGCCCTGGAGACGCGTGCTGCGGCAAATCGATTATTGTATCCCAACCAGAGAT<br>CGTCTCGTTCACTCTCATCCCAGCCGATACTGCGGCCTATTAGGGACAGAGCAGTGCCACAGACTGCAGTTGATCATGCCAGAGTAGAGACAGAAATGACGCCAAGAGGCTCTG<br>ATACAATCTCCTCATTGAGACCGTTTACCCTCTGCTTTCGAACCAATAACGGGCAATTACCAGACTACTGACTATCTTATTAGCTCTTTCCCTCAATTGAGAGCGCAAAGTCTGTCT<br>CCAGCTACAAATGGTAAACTTCCCTCTTGTCACTTGAAGGGATACAAGTTGATTTTTCACAATTGTAGGGGTGAGAGTAGTACAATGGTAAAAAGGTTTTAAGGGATTTAACAATCG<br>TGATAGAGGAACTGAACACTCCTGAGAATAGCACTACATCTGTTTGCAGACGTGATGTCCAGCACATAGAGTTCACTAACCACGCTGCAACAACTCATGTAGCTATAATACTTCCA<br>ACTATACTTACATACAGTACTGCCATCACTCCGGTAATCCAGACGAATCTGGTAAGAAGTGCAGGATAGCAGACCCAAGTAGAGCCAGGCATTTTGTTCTACAACCCTTGGAATAT<br>CCGCCACTCATCCGGCACTCGTAAGGGCCATCATGCCATCGGCCACAGCAAGAGGCGAATTGCATTGGGCAACTCGGGGTAGCATGCTGCCGGGGGCGACCTTCTGCAAAGT<br>GACTACACGGTGAGGTCTCCAATACAGTTTTTTGGCATTTAGCATGATTGCTCCTAGGCAATCTACAAGAGCGACAACTCCTTTCTGAGATGGGAGGGGAGTGTACCCTTGTTTT<br>GCCCCTGAATCTATACCTGACTGAGGGTAGGTGGGAGGTTCTTCCCGCAAGAATCATATTGCCTTTCAGAACAATACTTGTCTCCTACATCCCTTGGTTAGAAAGATACGGACCA<br>GCTTAAAAACATCCAGAATCACTAATGCCATAAGTGCGCAAGTGAGCACTGGGTGATGCATGGGGTCGATTAATTGCGAGAAAGCAGATTCCCTGGAATTGACCCTGTAATGCGG<br>CCGAGTCTCCTCACAGCCCAATATGCAAAACCCATGGCCATCATTGAAAGCGAAAAATCGGAAACAGTGTTTTAGAACCCAGAGATCCCAAGGGGAAGTTTCAGTCTTTCCCACT<br>CAAAGGGTGGCTGTATCAAGGTAAGGGCCTAGCGCCCAGATCATGGTAGGGTGCCATAGCATATGACACAGGTTACTCAGGAGATGTGATAACCTGTCGTAACTGAAGTAAAAT<br>TTTTGAACACACCAAACATGGCATCAGTCCTAAGTAGCCGCATGAGCAAATGGGAAATTTTTACGCCTGTACTAGCTTTCAAAATGAGCCTTGATAAGCAAAATAAAAAAAAACAAG<br>GGAATATACAGGAGGGAAATACCAGTAGAGAACCACCCAGCATGGGTAGACTCTATGAAATAACCTTTGCATGGCAGGCCTGAGAAATCATGAGCACAAACCGGAAACAGAAAA<br>AGAGGGCTACACAACCTGGACCCTCTGAAACTCATTCATGAGCAGTAGAAGTACACTTAGTTTAACGCCTATTAAGGCATTGATGATGCGCTGTCATCGTTTCACAGCATGTCATC<br>ATCTGAATTGTTTGCGCTGGGATAAGGCTGTGGGGCTGGTATCCAAAGACAACGCATTTTCATCTTGCATAGACCTGGTTCATGAAAAGACAGTTCCAATCATTCTGAGGCATCGT<br>AAGGAAAAGCATCATCCAGATTATGTCAATGTAGCAACCCACAGAGACTTGGTTTCGTTGCCTCAAAGAGATCCGTCGCTACTACTGTTCAAGGGGAGCGATCAGCATAAGATCA<br>GCAATGATTCCATTCCGCTTTGCCGATCCCTTAAGCAAGTGGGAGGGAATAAATCTTAATACGCGATGTAAGATGTGGCTTTGCGTTCCCTTTCACAAAGCAATATCAGAAAATCA<br>CTCCCACACTTACTCAGTATCAAATGTTGAGGCGCACCGATTGCCAAGACTCGGAAAGTGGTTGGGCAGCAGAGTTACTGAGCCATGAAAATTCAGCTGTATGATTAGACCTAAG<br>TTAAAAAAACGGTCAGAGGTTTAGGGAAACTTTTGTGGAAGGCTACAGGAGTGTGACTTCACCTATCAGGTCGGCCCACCTGTTTCCACCGCCTCATGACCAACACAGGGGTGG<br>TTGAAAGTCCAAGATCCTTCAAACTGTGCGACCTAGTAAAAATGATCCGGCCAGTTACTTCTCGTCATCGCAGAGAATCAACTGTCGGCCCCATTTTTATCGTAACAGTGCATTGA<br>TTATCACTTCATCACATGGGCCATGTCAATTCAGAGCTAGAATATTTGAAGTAGAGTAACTCGCTCTTTCTTGGAAGGGGGGAGAGAGGGAAGTGTAGCTTAAAGCTAAATTAATG<br>GATTCAAACACCCTCTTGGACTTCCCGTTGCTGATTATAGAGGTCGTGCATTTCCGGCCTTTATGCCACATTTGAAGGAACTTATCGGGAAGATGGCAAGAGTGCAGGGAAGACA<br>ACTTTCGTCACGAGAGTGAATAACGTCCTACTCTGGCGTCGATGAGGGA |
| LMLv2-T05 | CAATCCGCCCTCACTACAACCGTAATACGACTCACTATAGTTGCAATGGCTGGCGGTAATATTGTTCTGGATATTACCAGCAAGGCCGATAGTTTGAGTTCTTCTACTCAGGCAAG<br>TGATGTTATTACTAATCAAAGAAGTATTGCTACAACGGTTAATTTGCGTGATGGACAGACTCTTTTACTCGGTGGCCTCACTGATTATAAAAACACTTCTCAGGATTCTGGCGTACC<br>GTTCCTGTCTAAAATCCCTTTAATCGGCCTCCTGTTTAGCTCCCGCTCTGATTCTAACGAGGAAAGCACGTTATACGTGCTCGTCAAAGCAACCATAGCCTACAACCAAGGTGGTG<br>TTTCGAAGACATTGCCTCTTGGCAAGAAACATTGAATCCACCAGACGTGGGCACCTCAACAAACCAGATCCCAGACAAACAGGTGTGGCAAAAGACTAATGAGCATGCAAGGATT<br>CAGAGGGGCCCCATTGACTGCTGCATCAGAAGCCCAAGCTTACTTCTTGCTGGTGGGCAACTGACAACGTCAAGGCCACGAGCCCCCGCCTGCGCCCGTATCATTATCTGTCC<br>CCCTTTGAAGATAGAATAAACTTTTTCGCCGTTAATGGCTCATGGGCCAAGGAAAACTGAGCAGCTAAGTGACCTGCCACCTGTCGGCCGTTAGGTAGCTTCCATCTCCCTCTCT<br>ATTTGAGAATATAGAGGCAGTAAAGAAATCGTTCTGTGTTCAGCTGTTCATCGGCTGGGACATAGTTCATAATTTGCGCTGATTCCCTAACTCTTGCTGGCCTGATAGCCAACAGT<br>CATGCTACCCGAAGTCTTTAATTAGTTTCGCCAATTCAACAAGAGGGTTGGCCCGTAAGAATGGAAGCGGAGCCGATGGCTCAATGTGGATACCCTCAAATACCAAACCCAACAC<br>CCGATGGTACTAATCCTTTAGGAGCCTATCTCTACCATATGAATAGATCGTTCCATAGGGCATGCATGATGCCCATTTCGTGGAAGGAGCAAGTCGACTCTTCAGGGCGGGGAGA<br>CAAACAGCCACCGATTTGGTCAACTCTAAATGACAATGCGGAAACTATAATAAGTATAGCGGTTATTCTGCTTCACCCAAGAAGTCGGTTCCACGGGACGTTCAAGGAAAGTAGTT<br>TCAAGAACGTTCACATTCATGAACGTACCAGCAACGCAAGTTCTAAGACCCAGACCCACGTGCCCTGGAGACGCGTGCTGCGGCAAATCGATTATTGTATCCCAACCAGAGATC<br>GTCTCGTTCACTCTCATCCCAGCCGATACTGCGGCCTATTAGGGACAGAGCAGTGCCACAGACCGCAGTTGATCATGCCAGAGTATAGACCGAAATGACGCCAAGAGGCTCTGA<br>TACAATCTCCTCATTGAGACCGTTTACCCTCTGCTTTCGAACCAATAATGGGCAATTACCAGACTACTGACTATCTTATCAGCTCTTTCCCTCAATTGAGAGCGCAAAGTCTGTCTC<br>CAGCTACAAATGGTAAACTTCCCTCTTGTCACTCGAAGGGATACAAGTTGATTTTTCACAATTGAAGGGGTGAGAGTAGTACAATGGTAAAAAGGTTTTAAGGGATTTAACAATCG<br>TGATAGAGGAACTGAACACTCCTGAGAATAGCACTACATCTGTTTGCAGACGTGGTGTTCAGCACATAGAGTTCACTAACCATGCTGCAAAAACTCACGTAGCTTTAATACTTCCA<br>ACTATACTTACACACAGTACTGCCATCACTCCGGTAATCCAGACGAATCTGGTAAGAAGTGCAGGATAGCAGACCCAAGTGGAGCCAGGCATTTTGTTCTACAACCCTTGGAATA<br>TCCGCTACTCATCCGGCACCCGTAAGGGCCATCATGCCATCGGCCACAGCAAGAGGTGAATTGCGTTGGGCAACTCGGGGTAGCATGCTGCCGGAGGCGACCTTCTGCAAAGT<br>GACTACACGGTGAGGTCTCCAATACAGTTTTTTGGCATTTAGCATGATTGCTCCTAGGCAATCTACAAGAGCAACAACTCCTTTCTGAGATGGGAAGGGAGTGTACCCTTGGTTTG<br>CCCCTGAATCTATACCTGACTGAGGGTAGCTGGGAGGTTCTTCCCGCAAGAATCATATTGCCTTTCAGAACAATACTTGTCTCCTACATCCCTTGGTTAAAAAGATACGGACCAGT<br>TTAAAAACATCCAGAATCACTGATGCCATAAGCGCGCAAGTGAGCACTGGGTGATGCATGGGGTCGATTAATTGCGAGAAAGCAGATTCCCTGGAATTGACCCTGTAATGCGGC<br>CGAGTCTCTTCACAGCCCAATATGCAAAACCTATGGCCATGATTGAAAGCGAAAAATCGGAAGCAGTGTTTTAGAACCCAGAGATCCCAAGGGGAAGTTTCATTCTTTCCCACTCA<br>AAGGGTGGCTGTATCAAAGTATGGGCCTAGCGCCCAAATCATGGTAGGGTGCCATGGCATATGACACAGGTTACTCAGGAGATGTGATAACCTGTCATGACTGAAGTAAAATTTT<br>TGAACACACCCAACATGGCATCAGTCCTAAGTAGCCGCATGAGCAAATGGGAAATTTTTACGCCTGTACTAGCTTTCAAAATGAGCCTTGATATGCATAATAAAAAAAAACAAGGG<br>AATATACAGGAGGGAAATACCAGTAGTGAACCACCCAGCATGGGTAGACTCTATGAAATAACCTTTGCATGGCAGGCCTGAGAAATCATGAGCACAAACCGGAAACAGAAAAAGA<br>GGGCTACACAACCTGAACCCTCTGAAACTCATTCATGAGCAATAGAAGTACACTTAGTTTAACGCCTATTAAGGCATTGATGATGCGCTGTCATCGTTTCACAGCATGTCATCATC<br>TGAATTGTTTGCACTGGGATAAGGCTGTGGGGCTGGTATCCAAAGACAACGCATTTTCATCTTGCACAGACCTGGTTCATGCAAAGACAGTTCCAATCATTCTGAGGCATCGTAA<br>GGAAAAGCATCATCGAGATTATGTCAATGTAGCAACCCACAGAGACTTGGTTTCGTTGCCTCAAAGAGATCCGTCGCTACTACTGTTCAAGGGGAGCGATCAGCAAAGGACCAG<br>CAATGATTACATTCCGCTTTGCCGATCCCTTAAGCCAGTGGGAGGGAATAAATCTTAATATGCGATGGAAGGTGTGGCTTTGCGTTCCCTTTCACAAAGCAATATCAGAAAATCAC<br>TCCCACACTTACTTAATATCAAATGTTGAGGCGCACCGATTGCCAAGACTCGGAAAGTGGTTGGGCAGCAGAGTTACTGAGCCATGAAAATTCAACTGTATGATTAGACCTAAGTT<br>AAAAAAATGGACAGAGGTTTAGGGAAACTTTTGTGGAAGGCTACAGGAGTGTGACTTCACCTATCAGGTCGGCCCACCTGTTTCCACCGCCTCATGACCAACACAGGGGTGGTT<br>AAAAGTCCAAGATCCTTCAAACTGTGCGACCTAGTAAAAATGATCCGGCCAGTTAGTTCTCGTCATCGCAGAGAATCAACTGTCGGCCCCATTTTGATCGTAACAGTGCATTGATT<br>ATCACTTCATCACTTTGGCCATGTCAGTTCAGAGCTGGAATATTTGAAGTAGAGTAACTCGCTCTTTCTTAGAAGGGGGGAGAGAGGGAAGTGTAGCTTAAAGCTAAATTAATGGA<br>TTCAAACACCCTCTTGGACTTCCCGTTGCTGATTATAGTGGTCGTGCATTTCCGGCCTTTATGCCACATTTGAAGGAACTTATCAGGAAAATGGCAAGAGTGCAGGGAAGACAACT<br>TTCGTCACGAGAGTGAATAACGTCCTACTCTGGCGTCGATGAGGGA |
| LMLv2-T06 | CAATCCGCCCTCACTACAACCGTAATACGACTCACTATAGTTGCAATGGCTGGCGGTAATATTGTTCTGGATATTACCAGCAAGGCCGATAGTTTGAGTTCTTCTACTCAGGCAAG<br>TGATGTTATTACTAATCAAAGAAGTATTGCTACAACGGTTAATTTGCGTGATGGACAGACTCTTTTACTCGGTGGCCTCACTGATTATAAAAACACTTCTCAGGATTCTGGCGTACC<br>GTTCCTGTCTAAAATCCCTTTAATCGGCCTCCTGTTTAGCTCCCGCTCTGATTCTAACGAGGAAAGCACGTTATACGTGCTCGTCAAAGCAACCATAGCCTACAACCAAGATGGTG<br>TTCCGAAGACATTGCCTCTTGGCAAGAAACATTGAATCTACCAGACGTGGGCACCTCAACAAACCAGACCCTAGACAAACAGGTGTGGCAAAAGACTCATGAGCATGCAAGCATT<br>CAGAGGGGCCCCATTGTCTGCTGCATCAGAAGCCCAAGCTTGCTTCTTGCTGGTGGGCAACTGACAACGTCAAGGCCACGAACCCCCGCCTGCGCCCGTATCATTATCTGTCCC<br>CCTTTGAAGATAGAATAAACTTTTTCGCCGTTAATGGCTCATGGGCCAAGGAAAACTGAGCAGCTAAGTGACCTGCCACCTGTCGGCCGTTAGGTAGCTTCCATCTCCCTTTCCA<br>TTTGAAAATATAGAGGGAGTAAAGAAATCGTTCTGTATTCAGCTGTTCATCGGCTGGGACATAGTTCATAATTTGCGCTGATTCCCTAACTCTTGCTGGCCTGATAGCCAACAGTC<br>ATGCTACCCGAAGTCTTTAATTAGTTTCGCCAATTCAACAAGAGGGTTGGCCCGTAAGAATGGAAGCGGAGCCGATGGCTCAATGTGGATCCCCTCGAATATCAAACCCAACACC<br>CGATGGTACTAATCCTTTAGGAGCCTATCTCTACCGTATGAATAGATCGTTCCATAGGGCATGCATGATGCTCATTTCGTGGAAGGAGCAAGTCGACTCTTCAGGGCGGGGAGAC<br>AAACAGCCACCGATTTGGTCAACTTTAAATGACAATGCGGAAACTATAATAAGTATAGCGGTTATTCTGCTTCACCCAAGAAGTCGGTTCCACGGGACGTTCAAGGAAAGTAGTTT<br>CAAGAACGTTCACACTCATGAACGTACCAACAACGCAAGTTCTAAGACCCAGACCCACGTGCCCTGGAGACGCGTGCTGCGGCAAATGGATTATTGTATCCCAACCAGAGATCG<br>CCTCGTTCACTTTCATCCTAGCCGATACTGCGGCCTATTAGGGACAGAGCAGTGTCACAGACCGCAGTTGATCATGCCAGAGTAGAGACAGAAATGACGCCAAGAGGCTCTGAT<br>ACAATCTCCTCATTGAGACCGTTTACCCTCTGCTTTCGAACCAATAATGGGCAATTACCAGACTACTGACTATCTTATCAGCTCTTTCCCTCAATTGAGAGCGCAAAGTCTGTCTCC<br>AGCTACAAATGGTAAACTTCCCTCTTGTCACTTGAAGGGATACAAGTTGATTTTTCACAACTGAAGGGGTGAGAGTAGTACAATGGTAAAAAGGTTTTAAGGGATTTAACAATCGT<br>GATAGAGGAACTGAACACTCCTGAGAATAGCACTACATCTGTTTGCAGACGTGATGCCCACCACATAGAGTTCACTAACCACGCTGCAAAAACTCATGCAGCCTTAATACTTCCAA<br>CTATACTTACATACAGTACTGCCATCACTCCGGTAATCCAGACGAATCTGGTAAGAAGTGCAGGATAGGAAACCCAAGTGGAGCCAGGCATTTTGTTCTACAACCCTGGGAATAT<br>CCGCTACTCATCCGGCACTCGTAAGGGCCATCATACCATCGGCCACAGCAAGAGGTGAATTGCATTGGGCAACTCGGGGTAGCATGCTGCCGGGGGCGACCTTCTGCAAAGTG<br>ACTACACGGTGAGGTCTCCAATACAGTTTTTTGGCATTTAGCATGATTGCTCCTAGGCAATCTACAAGAGCGACAACTCCTTTCTGAGATGTGAAGGGAGTGTACCCTTGGTTTGC<br>CCCTGAATCTATACCTGACTGAGGGTAGGTGGGAGGTTCTTCCCGCAAGAATCATATTGCCTTTCAGAACAATACTTGTCTCCTACATCCCTTGGTTAAAAAGATACGGACCAGTT<br>TAAAAACACCCAGAATCACTAATGCCATAAGTTCGCAAGTGAGCACTGGGTGATGCATGGGGTCGATTAATTGCGAGAGAGCAGATTCCCTGGAATTGATCCTGTAATGCGGCCG<br>AGTCTCTTCACAGCCCAATATGCAAAACCTATGGCCATCATTGAAAGCGAAAAATCGTAAACAGTGTTTTAGAACCCAGAGATCCCAAGGGGAAGTTTCATTCTTTCCCACTCAAA<br>GGGTGGCTGTATCAAGGCATGGGCCTAGCGCCCAAATCATGGTAGGGTGCCATAGCATACGACACAGGTTACTCAGGAGATGTGATAACCTGTCATGACTGAAGTAAAATTTTTG<br>AACACACCAAACGTGGCATCAGTCCTAAGTAGCCGCATGAGGAAATGGGAAATTTTTACGCCTGTACTAGCTTTCAAGATGAGCCTTGATAAGCATAATAAAAAAAAACAAGGGAA<br>TATACAGGAGGGAAATACCAGTAGAGAACCACCCAGCATGGGTAGACTCTATGAAATAACCTTTGCATGGCAGGCCTGAGAAATCATGAGCACAAACCGGAAACAGAAAAAGAG<br>GGCTACACAACCTGAACCCTCTGAAACTCATTCATGAGCAATAGAAGTACACTTAGTTTAACGCCTATTAAGGCATTGATGATGCGCTGTCATCGTTTCACAGCATGTCATCACCT<br>GAATTGTTTGCACTGGGATAAGGCTGTGGGGCTGGTACCCAAAGACAACGCATTTTCATCTTGCATAGACCTGGTTCATGAAAAGACAGTTCCAATCATTCTGAGGCATCGTAAG<br>GAAAAGCATCATCCAGATTATGTCAATGTAACAACCCACAGAGACTTGGTTTCGTTGCCTCAAAGAGATCCGTCGCTACTACTGTTCAAGGGGAGCGACCAGCATAGGATCAGCA<br>ACGATTACATTCCGCTTTGCCGATCCCTTAAGCCACTGGGAGGGAATAAATCTTAATATGCGATGGAAGATGTGGCTTTGCGTTCCCTTTCACAAAGCAATATCAGAAAATCACTC<br>CCACACTTACTTAGTATCAAATGTTGAGGCGCACCGATTGCCAAGACTCGGAAAGTGGTTGGGCAGCAGAGTTACTGAGCCATGAAAATTCAGCTGTATGATTAGACCTAAGTTA<br>AAAAAATGGTCAGAGGTTTAAGGAAACTTTTGTGGAAGGCTACAGGAGTGTGACTTCACCTATCAGGTCGGCCCACTTGTTTCCACCGCCTCATCACCAACACAGGGGTGGTTGA<br>AGGTCCAAGATCCTTCAAACTGTGCGACCTAGTAAAAATGATCCGGCCAGTTAGTTCTCGTCATCACAGAGAATCAACTGTCGACACCATTTTGATCGTAACAGTGCATTGATTAT<br>CACTTCATCACTTGGGCCATGTCAATTCAGAGCTAGAATATTTGAAGTAGAGTAACTCGCTCTTTCTTGGAAGGGGGGAGAGAGAGAAGTGTAGCTTAAAGCTAAATTAATGGATT<br>CAAACACCCTCTTGGACTTCCCGTTGCTGATTATAGAGGTCGTACATTTCCGGCCTTTATGCCACATTTGAAGGAACTTATCAGGAAAATGGCAAGAGTGCAGGGAAGACAACTTT<br>CGTCACGAGAGTGAATAACGTCCTACTCTGGCGTCGATGAGGGA |
